# Epilepsy Mutations Database: A Clinically Phenotyped, Mechanistically Annotated, and Precision-Therapeutic Resource for Monogenic Epilepsies

**DOI:** 10.64898/2026.12.07.26369874

**Authors:** Alper Karagöl, Taner Karagöl

**Author notes:** Broad Institute of MIT and Harvard, and Department of Mechanical Engineering, Massachusetts Institute of Technology, Cambridge, MA, USA. McGovern Institute for Brain Research, Massachusetts Institute of Technology, Cambridge, MA, USA. These authors contributed equally to this work. Corresponding authors (A.K.); (T.K.).

## Abstract

**Background:** Sequencing has identified hundreds of monogenic epilepsy genes, yet existing repositories rarely unify biophysical direction-of-effect, standardized electroclinical phenotyping, variant-level patient counts, and antiseizure medication (ASM) safety directives across molecular pathways.

**Methods:** We built the open-access Karagöl Research Epilepsy Mutations Database (v2.4; https://www.karagolresearch.com/epilepsy-mutations), manually curating 300 PubMed-verified pathogenic variants (`KRE-001`–`KRE-300`) across 213 genes, 9 molecular classes, 362 publications (1992–2026), and 2,398 clinical cases. We performed multivariable logistic regression (5-fold cross-validated AUC), Benjamini–Hochberg false-discovery-rate (FDR) biomarker enrichment, domain mapping, and 10,000-iteration bootstrap sensitivity analyses.

**Results:** Case burden was heavily right-skewed (variant Gini = 0.641, 95% CI 0.597–0.673) and differed across classes (Kruskal–Wallis *H* = 30.28, *p* = 0.0002), led by Mitochondrial/Metabolic/PME disorders (32.4% of cases). Mechanisms segregated sharply by class (χ^2^ = 208.08, p = 1.06 × 10^−27^): multivariable modeling predicted gain-of-function (CV AUC = 0.847; ion-channel aOR = 8.29, missense aOR = 14.71, *de novo* AD aOR = 2.93), and intra-gene bidirectional GoF/LoF opposition was 15.5-fold enriched in ion channels (33.3% vs. 3.1%, *p* = 0.0094). Early-life onset (≤12 months) occurred in 61.7% of variants, while initial MRI was normal in 61.3% (83.5% in ion channels; OR = 4.74, *p* = 9.14 × 10^−8^). FDR scanning identified 26 phenotype–class biomarkers (led by mTOR/GATOR1 cortical malformations, OR = 54.38, *q* = 3.95 × 10^−12^). Mechanism-guided therapies (Tiers 1A–1B; 47.3% of variants) covered 58.5% of cases (95% CI 47.6%–68.6%), rising to 74.4% (95% CI 65.3%–82.1%) with contraindication-guided selection (Tier 2). Drug-exacerbation alerts affected 24.0% of variants (38 sodium-channel blocker, 11 valproate), independently predicted by myoclonic semiology (aOR = 6.33, *p* = 7.36 × 10^−7^).

**Conclusions:** Unifying biophysical mechanisms, electroclinical phenotyping, patient counts, and ASM safety alerts across 213 genes demonstrates that nearly three-quarters of documented monogenic epilepsy cases are clinically actionable and establishes a FAIR benchmark for precision epileptology.

## 1. Introduction

Epilepsy affects more than 50 million individuals worldwide, and monogenic etiologies explain a growing proportion of both self-limited familial epilepsies and severe developmental and epileptic encephalopathies (DEEs) [1,2,8]. Over the past three decades—progressing from linkage mapping and positional cloning in the 1990s [27,31,34] to clinical trio exome, genome, and long-read sequencing [4,6,28]—molecular neurogenetics has revealed profound mechanistic diversity encompassing voltage- and ligand-gated ion channels, synaptic vesicle exocytosis and cytoskeletal complexes, active ion pumps and solute carriers, mechanistic target of rapamycin (mTOR)/GATOR1 signaling regulators, chromatin remodelers, and inborn errors of cerebral metabolism [13,17,19,22,23].

A defining translational principle of precision epileptology is that gene-level diagnosis alone is frequently insufficient for therapeutic decision-making: distinct pathogenic alleles within the same gene can exert opposing biophysical effects and demand mutually exclusive antiseizure medications (ASMs). Canonical examples include *SCN1A*, where loss-of-function (LoF) and haploinsufficiency cause Dravet syndrome or GEFS+ and render sodium-channel blockers (SCBs) strictly contraindicated [1,2], whereas gain-of-function (GoF) missense substitutions produce early-infantile DEE responsive to SCBs; *SCN2A*, where neonatal-onset GoF variants respond rapidly to high-dose SCBs while later-onset LoF alleles worsen on identical agents [3]; and potassium- or NMDA-receptor channelopathies (*KCNQ2, KCNA2, KCNT1, GRIN2A, GRIN2B*), in which biophysical direction-of-effect governs eligibility for channel blockers, 4-aminopyridine, memantine, or L-serine [5–7,11,12]. Equally urgent are treatable neurometabolic epilepsies—including pyridoxine-dependent epilepsy (*ALDH7A1*), pyridox(am)ine-5′-phosphate oxidase deficiency (*PNPO*), GLUT1 deficiency (*SLC2A1*), biotin–thiamine-responsive basal ganglia disease (*SLC19A3*), uridine-responsive *CAD DEE*, and *GOT2* deficiency—where early molecular recognition enables disease-modifying metabolic bypass therapy [17,23,24,36–38], alongside mitochondrial polymerase-γ (*POLG*) syndromes in which valproate exposure precipitates fatal hepatotoxicity [25,26].

Despite major advances in genomic curation, a persistent gap divides variant-level archives from bedside clinical epileptology. High-throughput repositories such as ClinVar and HGMD catalog massive numbers of sequence assertions but rarely structure biophysical direction-of-effect, ILAE electroclinical trajectories, patient-level cohort case counts, or ASM contraindication directives in a uniform schema. Gene-level catalogs (e.g., OMIM, Genes4Epilepsy) summarize locus validity without resolving intra-gene mechanistic opposition, whereas channel-specific portals (e.g., SCN-Portal, GRINdb) exclude the roughly 70% of monogenic epilepsy pathways lying outside ion channels. Moreover, few cross-class resources have formally quantified multivariable predictors of biophysical mechanism, false-discovery-rate (FDR)-controlled electroclinical biomarker specificity, or the statistical robustness of precision-medicine actionability across documented clinical case burdens.

To address these gaps, we developed the **Karagöl Research Epilepsy Mutations Database** (Release v2.4; https://www.karagolresearch.com/epilepsy-mutations), an open-access, literature-verified registry integrating 300 pathogenic variants across 213 genes, 362 unique PubMed-indexed publications, and 2,398 documented clinical cases. Here, we detail the curation architecture and FAIR web/export platform, and present an in-depth quantitative investigation combining univariate stratification, multivariable predictive modeling, intra-gene bidirectional divergence analysis, FDR-adjusted electroclinical biomarker mapping, structural domain localization, and 10,000-iteration bootstrap sensitivity testing.

## 2. Materials and Methods

### 2.1 Literature Curation Protocol and Inclusion Criteria

Variant curation followed a physician-led, standardized protocol designed to capture broad pathway representation alongside rigorous primary literature verification (**Supplementary Note 1**). Candidate variants were identified from peer-reviewed human genetics, neurology, and epileptology studies indexed in PubMed/MEDLINE (1992–2026). Inclusion required five mandatory criteria: (i) confirmed human pathogenic or disease-causing status in an epilepsy or DEE phenotype; (ii) unambiguous coding DNA (`hgvsC`) and protein (`hgvsP`) nomenclature mappable to a canonical RefSeq transcript (`NM_*`) and UniProt accession; (iii) verifiable primary publication with valid PubMed identifier (PMID) and Digital Object Identifier (DOI); (iv) documented electroclinical phenotyping (seizure semiology and onset window); and (v) explicitApproval and Consent to Participately enumerated variant-specific proband or pedigree case count (`reportedCases` ≥ 1) paired with transparent provenance (`caseCountBasis`). Variants of uncertain significance (VUS), benign polymorphisms, unverified preprints, and entries lacking primary PMID provenance were excluded. The complete curated registry of all 300 variants and 213 indexed genes is provided in **Supplementary Tables S1–S2**.

Where foundational gene-discovery reports were expanded by subsequent genotype–phenotype cohorts, patch-clamp functional studies, or precision-therapy trials, secondary PubMed-verified references were linked (123/300 entries; 41.0%), yielding 362 unique PubMed-verified publications (266 primary and 96 additional secondary citations; **Supplementary Table S3**). To prevent double-counting across overlapping registries, `reportedCases` strictly records the explicitly documented variant-specific affected individuals from the cited benchmark cohort or case series.

### 2.2 Controlled Schema and Standardized Taxonomies

All 300 entries (`KRE-001`–`KRE-300`) conform to a strictly typed 24-field schema spanning four interoperable layers:

- **Molecular & Sequence Layer:** Unique ID (KRE-###), HGNC gene symbol, protein name, UniProt ID, canonical RefSeq transcript (NM_*), HGVS hgvsP/hgvsC, legacy notation, variant type (*Missense, Nonsense, Frameshift, In-frame Indel, Repeat Expansion*), and functional protein domain.
- **Taxonomic & Biophysical Layer:** Non-overlapping assignment across 9 molecular classes, 7 inheritance modes (*De novo AD, Autosomal Recessive, Autosomal Dominant, X-linked Dominant, X-linked Recessive, Brain Somatic Mosaic, X-linked [Cellular Interference]*), 5 biophysical mechanisms (*Loss-of-Function, Gain-of-Function, Dominant-Negative, Haploinsufficiency, Mixed LoF/GoF*), and a curated mechanistic summary (`biophysicalEffect`).
- **Electroclinical Phenotyping Layer:** Syndrome name, free-text onset paired with 5 standardized onset bands (*Neonatal [<1 mo], Infantile [1–12 mo], Early Childhood [1–5 yr], Childhood / Adolescence [>5 yr], Variable*), structured ILAE seizure semiology array, EEG signature, brain MRI/MRS findings, comorbidities, and documented clinical ASM response.
- **Provenance & Precision-Therapy Layer:** Actionable precisionTherapy guidance, exact reportedCases and caseCountBasis, study design (*Gene Discovery Cohort, Clinical Cohort Study, Functional + Clinical Study, Clinical Case Report, Precision Therapy Case Report*), publication year, citation, PMID, DOI, and optional secondaryRef.

### 2.3 Deterministic Precision-Medicine Actionability and Safety Classification

To eliminate subjective post hoc classification, precision-medicine actionability was assigned programmatically (`analyze_dataset.py`; **Supplementary Note 1**) across four mutually exclusive tiers: Tier 1A (Established Mechanism-Targeted Therapy) denotes FDA/EMA-approved or guideline-standard etiology-specific therapies (e.g., pyridoxine in ALDH7A1, pyridoxal-5′-phosphate in *PNPO*, ketogenic diet in *SLC2A1*, biotin–thiamine in *SLC19A3*, uridine in *CAD*, sulfonylureas in *KCNJ11/ABCC8*, vigabatrin/everolimus in *TSC1/TSC2*, fenfluramine/stiripentol in *SCN1A*, ganaxolone in *CDKL5*, trofinetide in *MECP2*, and SCBs in *GoF SCN2A/SCN8A/SCN3A/PRRT2*); **Tier 1B (Mechanism-Guided / Repurposed Modulator)** captures literature-supported repurposed channel modulators, metabolic cofactors/bypass regimens, or targeted epilepsy surgery/neuromodulation (e.g., memantine/L-serine in *GRIN* disorders, 4-aminopyridine in KCNA2 GoF, quinidine in *KCNT1*, everolimus/lesionectomy in *DEPDC5*/mTORopathies, 4-phenylbutyrate in STXBP1/*SLC6A1*); **Tier 2 (Contraindication-Guided ASM Selection)** identifies variants lacking a targeted modulator that carry explicit evidence-based warnings against seizure-aggravating or toxic drugs; and **Tier 3 (Supportive / Empirical ASM Regimen)** designates variants managed with empirical broad-spectrum ASMs. Explicit drug-avoidance alerts (`avoid`, `contraindicated`, `worsens`, `exacerbates`, `aggravates`, `precipitates`) were audited independently across all tiers, with dedicated sub-audits for SCB avoidance and valproate toxicity.

### 2.4 Web Platform Architecture, Export Studio, and FAIR Interoperability

The live portal (https://www.karagolresearch.com/epilepsy-mutations) runs on a statically pre-rendered Astro/React architecture providing sub-second load times, zero-login public access, real-time full-text and multi-facet filtering (molecular class, biophysical mechanism, inheritance, onset band, case-count tier, and study design), expandable electroclinical/biophysical detail cards with direct PubMed/DOI/UniProt/RefSeq links, and an integrated **Export Studio** supporting CSV, TSV, JSON, BibTeX, and LLM-ready Markdown/YAML bundles under a Creative Commons Attribution 4.0 International (CC BY 4.0) license.

### 2.5 Statistical Analysis, Multivariable Modeling, and Sensitivity Testing

All analyses were executed reproducibly in Python 3 using Pandas (v2.2.2), NumPy (v2.1.0), and SciPy (v1.16.1), with 300 DPI figures rendered in Matplotlib (v3.10.5). Skewed continuous case counts are reported as medians (IQR) alongside means ± SD and compared via Kruskal–Wallis *H* and two-sided Mann–Whitney *U* tests. Categorical contrasts used Pearson’s *χ*^*2*^ and two-sided Fisher’s exact tests with odds ratios (OR) and 95% confidence intervals (CI); case inequality was quantified via Lorenz curves and Gini coefficients; temporal trends used Spearman’s rank correlation (*ρ*).

To isolate independent predictors while accounting for collinearity among genomic, mechanistic, and clinical attributes, we fit three exact maximum-likelihood estimation (MLE) multivariable logistic regression models via Newton–CG optimization (`run_additional_analyses.py`) predicting: (A) Gain-of-Function mechanism, (B) Mechanism-Guided Precision Therapy (Tiers 1A–1B), and (C) Explicit Drug-Contraindication Alert. Model parameters are reported as adjusted odds ratios (aOR) with 95% Wald CIs derived from the exact inverse Fisher information matrix, likelihood-ratio test (LRT) *χ*^*2*^ *p*-values, McFadden pseudo-*R*^*2*^, and out-of-sample discrimination assessed via stratified 5-fold cross-validated area under the receiver operating characteristic curve (5-fold CV AUC). Across all 9 molecular classes × 18 standardized seizure, EEG, and MRI biomarkers (162 two-sided Fisher contrasts), multiple testing was controlled using the Benjamini–Hochberg false discovery rate (FDR; *q* < 0.05). Structural domain annotations were mapped into 8 canonical functional-domain groups to test motif localization. Parameter uncertainty was quantified using 10,000 non-parametric bootstrap resamples (percentile 95% CIs), and robustness of variant-to-case precision-medicine amplification was evaluated across five hotspot-trimmed and leave-one-class-out sensitivity scenarios.

## 3. Results

### 3.1 Taxonomic Coverage, Gene Diversity, and Clinical Case Concentration

Release v2.4 comprises 300 curated pathogenic variants (`KRE-001`–`KRE-300`) spanning 213 epilepsy-associated genes and 9 functional molecular classes (**Table 1, Figure 1A, Supplementary Tables S1–S2**). Forty-seven genes (22.1%) carry multiple curated alleles—capturing intra-gene phenotypic and mechanistic diversity in *SCN1A* (7 variants, 47 cases), *SCN2A* (6 variants, 51 cases), *KCNQ2* (6 variants, 36 cases), *SCN8A* (5 variants, 46 cases), *STXBP1* (5 variants, 46 cases), *KCNT1* (5 variants, 40 cases), *CDKL5* (4 variants, 20 cases), *SLC2A1* (4 variants, 17 cases), and *GRIN2A* (4 variants, 5 cases)—while 166 genes (77.9%) are represented by a single landmark pathogenic variant.

**Table 1.** Taxonomic distribution, clinical case burden, biophysical mechanism enrichment, early-life onset, and precision-medicine actionability across the nine molecular classes of Release v2.4 (*N* = 300 variants, 213 genes, 2,398 documented clinical cases).

| **Molecular Class** | **Variants n (%)** | **Genes (n)** | **Cases n (%)** | **Median Cases (IQR)** | **GoF (%)** | **Onset ≤12m (%)** | **Tier 1A/1B (%)** | **Drug Alert (%)** |
|---|---|---|---|---|---|---|---|---|
| **Synaptic Vesicle & Cytoskeleton** | 66 (22.0%) | 49 | 292 (12.2%) | 2.0 (1.0–4.0) | 7.6% | 71.2% | 18.2% | 18.2% |
| **Mitochondrial, Metabolic & PME** | 51 (17.0%) | 45 | 777 (32.4%) | 8.0 (3.0–17.0) | 2.0% | 51.0% | 58.8% | 43.1% |
| **Chromatin & Neurodevelopmental** | 41 (13.7%) | 33 | 353 (14.7%) | 4.0 (1.0–8.0) | 12.2% | 36.6% | 19.5% | 7.3% |
| **Voltage-Gated K+ & HCN Channel** | 32 (10.7%) | 18 | 150 (6.3%) | 2.5 (1.0–5.5) | 62.5% | 71.9% | 50.0% | 28.1% |
| **Ion Pumps & Membrane Transporters** | 29 (9.7%) | 20 | 153 (6.4%) | 2.0 (1.0–5.0) | 6.9% | 72.4% | 62.1% | 31.0% |
| **Ligand-Gated Ion Channel** | 29 (9.7%) | 21 | 136 (5.7%) | 2.0 (1.0–3.0) | 48.3% | 58.6% | 51.7% | 31.0% |
| **Voltage-Gated Na+ Channel** | 22 (7.3%) | 7 | 176 (7.3%) | 5.0 (2.0–12.8) | 59.1% | 86.4% | 90.9% | 27.3% |
| **mTOR & GATOR1 Pathway** | 22 (7.3%) | 14 | 321 (13.4%) | 3.0 (2.0–12.2) | 31.8% | 50.0% | 81.8% | 0.0% |
| **Voltage-Gated Ca2+ Channel** | 8 (2.7%) | 6 | 40 (1.7%) | 3.0 (2.0–4.5) | 87.5% | 75.0% | 62.5% | 25.0% |
| **All Classes Combined (v2.4)** | **300 (100.0%)** | **213** | **2,398 (100.0%)** | **3.0 (1.0–8.0)** | **24.7%** | **61.7%** | **47.3%** | **24.0%** |

**Figure 1.**
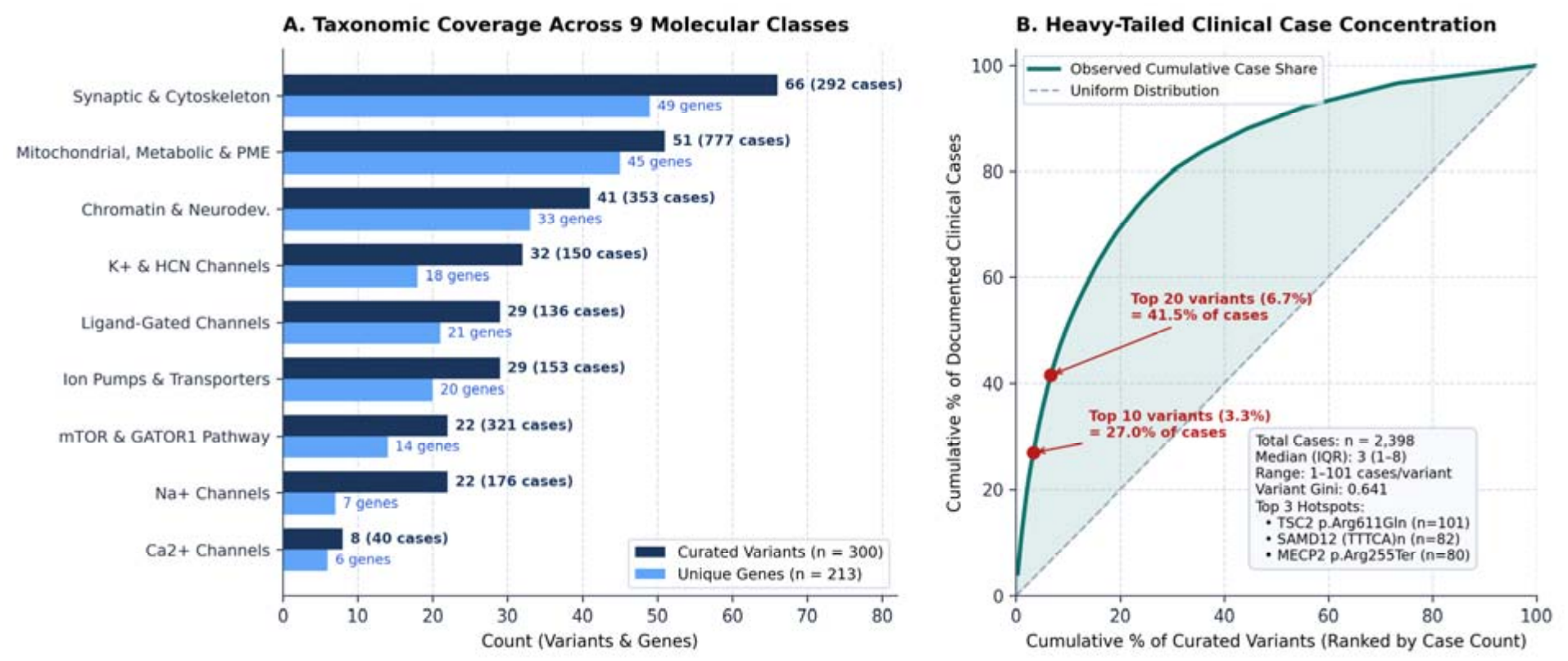
Molecular taxonomy and clinical case concentration across Release v2.4. **(A)** Curated variant counts versus documented clinical case counts (*N* = 2,398) across all nine molecular classes, demonstrating disproportionate case burden in Mitochondrial, Metabolic & PME (32.4%; Mann–Whitney *p* = 8.86 × 10^−6^) and mTOR & GATOR1 Pathway (13.4%). **(B)** Lorenz concentration curves across variants (Gini = 0.641; 95% bootstrap CI 0.597–0.673) and genes (Gini = 0.683) with leading clinical hotspots labeled.

Documented clinical case burden (2,398 total patients; median 3.0 [95% bootstrap CI 2.5–3.5], IQR 1.0–8.0, mean 7.99 ± 13.40, range 1–101) varied significantly across molecular classes (Kruskal–Wallis *H* = 30.28, *p* = 0.0002). Although Synaptic Vesicle & Cytoskeleton holds the most variants (66, 22.0%), *Mitochondrial, Metabolic & PME* accounts for nearly one-third of all documented clinical cases (777 cases, 32.4%; median 8.0 vs. 3.0 in all other classes, Mann–Whitney *U* = 8824, *p* = 8.86 × 10^−6^), propelled by founder alleles and large diagnostic series in *SAMD12, PDHA1, CSTB, ALDH7A1, PMM2, POLG*, and *PPT1* [23,26–29,33,34]. Lorenz analysis revealed pronounced clinical recurrence concentration (variant Gini = 0.641 [95% CI 0.597–0.673]; gene Gini = 0.683; **Figure 1B**): the top 10 variants (3.3%) account for 27.0% of cases, the top 20 (6.7%) for 41.5%, and the 70 recurrent/cohort variants (*n* ≥ 10; 23.3%) for 73.5% (1,762/2,398) of all patients (**Supplementary Figure S1**; top 12 recurrent clinical hotspots led by TSC2 p.Arg611Gln [*n* = 101], SAMD12 intronic expansion [*n* = 82], and MECP2 p.Arg255Ter [*n* = 80] are detailed in **Supplementary Table S4**).

### 3.2 Biophysical Mechanism Stratification Across Classes, Variant Consequences, and Inheritance

Across Release v2.4, Loss-of-Function accounts for 151 variants (50.3%; 1,628 cases), *Gain-of-Function* for 74 (24.7%; 502 cases), *Dominant-Negative* for 36 (12.0%), *Haploinsufficiency* for 28 (9.3%), and *Mixed LoF/GoF* for 11 (3.7%). Biophysical mechanisms stratify sharply across the nine molecular classes (*χ*^*2*^ = 208.08, df = 32, *p* = 1.06 × 10^−27^; **Figure 2A**; complete univariate test log in **Supplementary Table S5**). Ion-channel variants (*n* = 91) exhibit a **13.79-fold enrichment** for pure GoF compared with non-channel variants (*n* = 209): 59.3% (54/91) versus 9.6% (20/209; 95% CI 7.40–25.70, Fisher’s *p* = 5.72 × 10^−19^), led by Ca^2+^ (87.5%), K^+^/HCN (62.5%), Na^+^ (59.1%), and ligand-gated channels (48.3%). Conversely, *Mitochondrial, Metabolic & PME* alleles are 98.0% (50/51) LoF, with the singular GoF exception of the toxic intronic (TTTCA)n/(TTTTA)n repeat expansion in SAMD12 [28].

**Figure 2.**
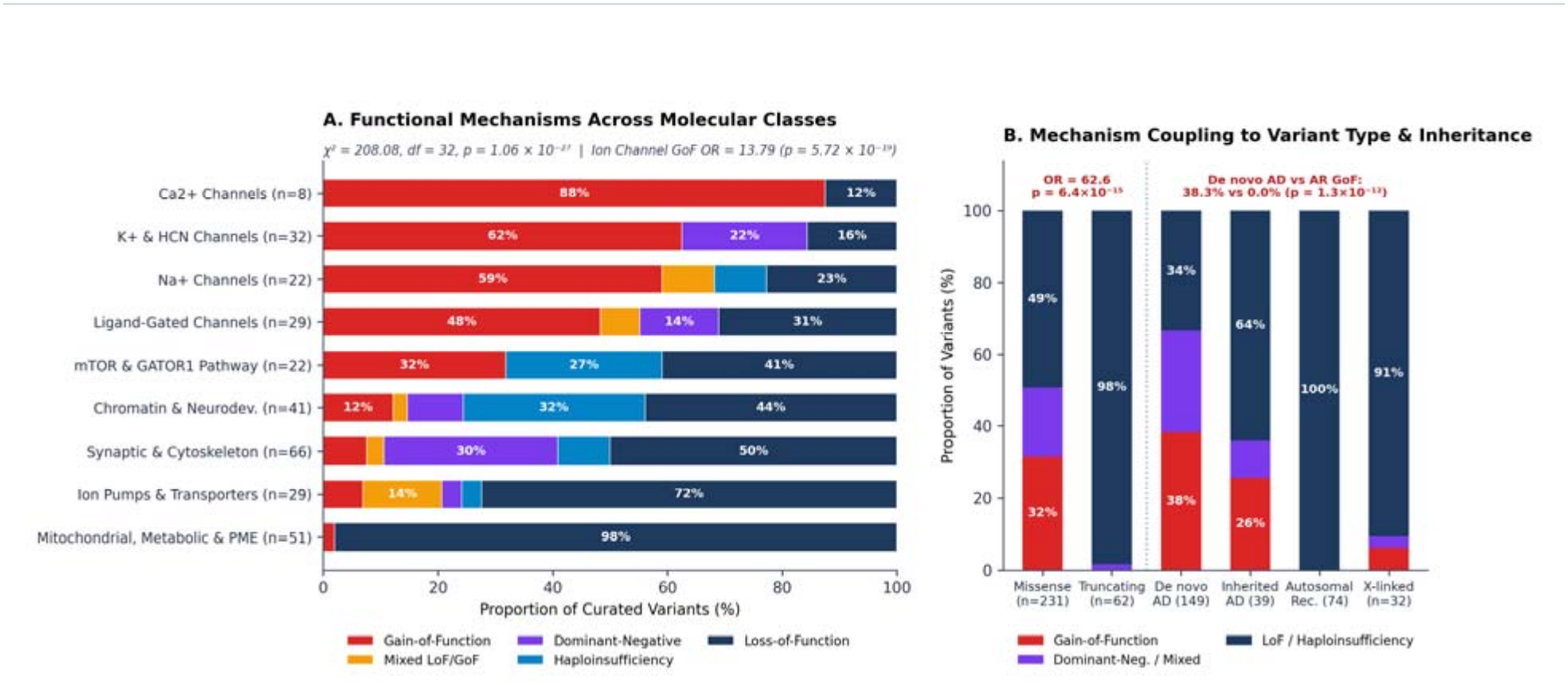
Biophysical mechanism stratification by molecular class, variant consequence, and inheritance mode. **(A)** Proportional mechanism distribution across all nine classes (χ^2^ = 208.08, *p* = 1.06 × 10^−27^; ion-channel GoF OR = 13.79). **(B)** Mechanism coupling to sequence consequence (missense vs. truncating GoF/DN/Mixed OR = 62.61, *p* = 6.39 × 10^−15^) and inheritance (*de novo* AD vs. autosomal recessive GoF: 38.3% vs. 0.0%, *p* = 1.31 × 10^−12^).

Sequence consequence and inheritance impose stringent mechanistic boundaries (**Figure 2B**). Missense alleles (*n* = 231, 77.0%) show a **62.61-fold enrichment** for GoF, dominant-negative, or mixed mechanisms relative to truncating alleles (nonsense + frameshift, *n* = 62): 50.6% (117/231) versus 1.6% (1/62; Fisher’s *p* = 6.39 × 10^−15^), the sole truncating exception being *GABRG2* p.Gln390Ter (KRE-226), which escapes nonsense-mediated decay and exerts dominant-negative endoplasmic-reticulum trapping of α1β2γ2 GABA_A_ subunits [10]. Likewise, *de novo* autosomal dominant variants (149, 49.7%) exhibit a 38.3% (57/149) GoF rate versus **0.0% (0/74)** among biallelic autosomal recessive alleles (Fisher’s *p* = 1.31 × 10^−12^). Non-Mendelian architectures— including 6 brain somatic mosaic variants (2.0%) and 3 X-linked cellular-interference PCDH19 variants (1.0%, 36 cases [14])—further expand mechanistic coverage.

### 3.3 Electroclinical Onset Windows, Seizure Semiology, EEG, and Neuroimaging Signatures

Overall, **61.7% (185/300)** of curated variants manifest within the first year of life—45 neonatal (<1 mo, 15.0%) and 140 infantile (1–12 mo, 46.7%)—peaking in Voltage-Gated Na^+^ (86.4%), Ca^2+^ (75.0%), Ion Pumps/Transporters (72.4%), K^+^/HCN (71.9%), and Synaptic/Cytoskeletal (71.2%) classes (**Supplementary Figure S2A**). Focal/focal-to-bilateral (77.3%), generalized tonic-clonic (72.3%), myoclonic (53.0%), tonic (48.7%), and epileptic/infantile spasms (42.7%) represent the dominant ILAE seizure semiologies (**Supplementary Figure S2B**). Curated variants exhibit substantial semiological complexity, with a median of 4.0 (mean 3.71) distinct seizure types per variant that differs significantly across molecular classes (Kruskal–Wallis *H* = 32.48, *p* = 7.64 × 10^−5^). On EEG, multifocal discharges (58.7%), diffuse slowing (49.0%), generalized spike/polyspike-wave (31.7%), focal discharges (30.0%), hypsarrhythmia (28.3%), and burst-suppression (14.3%) predominate. Crucially, **61.3% (184/300)** of variants present with a normal or initially normal brain MRI—rising to **83.5% (76/91)** among ion-channel variants versus **51.7% (108/209**) among non-channel variants (OR = 4.74, Fisher’s *p* = 9.14 × 10^−8^)—underscoring genetics-first testing in MRI-negative early-onset epilepsy.

### 3.4 Precision-Medicine Actionability and Pharmacogenomic Contraindication Safety

Precision-medicine actionability exhibits striking **variant-to-case amplification (Figure 3**; tier breakdown with 95% bootstrap CIs and representative gene–therapy pairs in **Supplementary Table S6**, and complete 184-variant actionable matrix in **Supplementary Table S7**). Mechanism-guided therapies (Tiers 1A + 1B) apply to 142/300 variants (47.3%; Tier 1A: 56 variants [18.7%], Tier 1B: 86 [28.7%]) yet encompass **1**,**404/2**,**398 clinical cases (58.5%; 95% bootstrap CI 47.6%– 68.6%)**. Incorporating Tier 2 contraindication-guided ASM selection (42 variants, 381 cases), **184/300 variants (61.3%) covering 1**,**785/2**,**398 clinical cases (74.4%; 95% bootstrap CI 65.3%–82.1%)** carry direct molecularly informed treatment directives, leaving only 613 cases (25.6%) in Tier 3 empirical care. Consistent with this amplification, clinically actionable variants (Tiers 1A–2) carry significantly higher per-variant patient counts than Tier 3 empirical variants (median 3.0 vs. 2.0; Mann–Whitney *U* = 12987.5, *p* = 0.0013), and ion-channel variants are 2.29-fold enriched for mechanism-guided therapy (61.5% vs. 41.1%, Fisher’s *p* = 0.0016). Explicit drug-exacerbation alerts occur in 72/300 variants (24.0%; 624 cases = 26.0%, 95% CI 17.4%–35.7%), comprising **38 sodium-channel blocker avoidance and 11 valproate toxicity contraindication** alerts.

**Figure 3.**
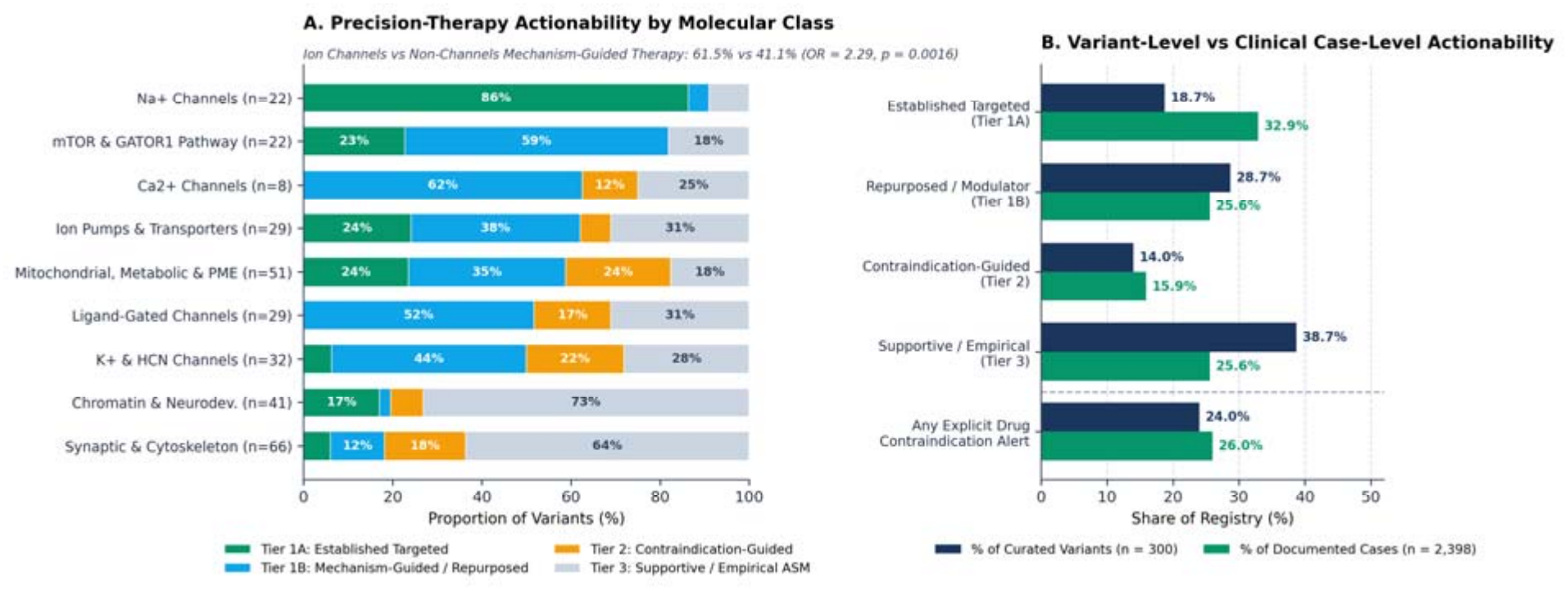
Precision-medicine actionability tiers and drug-contraindication landscape. **(A)** Therapeutic actionability tiers across all nine molecular classes (ion-channel vs. non-channel mechanism-guided therapy OR = 2.29, *p* = 0.0016). **(B)** Variant-level versus clinical case-level amplification (58.5% in Tiers 1A–1B; 74.4% in Tiers 1A–2) and explicit drug-contraindication breakdown (72 alerts including 38 sodium-channel blocker avoidance and 11 valproate contraindications).

### 3.5 Longitudinal Discovery Eras and Study-Design Evidence Profiles

Primary citations span 1992–2026 (median 2014; **Supplementary Figure S3A)**. While the *Pre-NGS / Linkage Era* (1992–2009) represents 28.3% of variants (85/300), it contributes 45.8% of clinical cases (1,098; median 5.0 cases/variant), whereas the *Early Exome* (2010–2015: 103 variants, 34.3%) and *Clinical Genomics* (2016–2020: 94 variants, 31.3%) eras drove locus discovery, yielding a modest inverse correlation between publication year and reported case count (Spearman *ρ* = −0.171, *p* = 0.0030). Case counts also varied significantly by primary study design (Kruskal–Wallis *H* = 19.26, *p* = 0.0007; **Supplementary Figure S3B**), highest in Clinical Cohort Studies (median 4.0) and *Gene Discovery Cohorts* (median 3.0) versus *Clinical Case Reports* (median 1.0).

### 3.6 Multivariable Predictive Modeling and Intra-Gene Bidirectional Mechanism Divergence

Because molecular class, sequence consequence, inheritance mode, and clinical semiology are partially collinear, we constructed three exact MLE multivariable logistic regression models across all 300 variants (**Table 2, Figure 4A**). **Model A (Gain-of-Function Mechanism)** achieved strong out-of-sample discrimination (LRT *χ*^*2*^ = 103.99, *p* = 1.39 × 10^−21^, McFadden *R*^*2*^ = 0.310, **5-fold CV AUC = 0.847**): ion-channel localization (aOR = **8.29**, 95% CI 4.28–16.04, *p* = 3.45 × 10^−10^), missense consequence (aOR = **14.71**, 95% CI 1.92–112.41, *p* = 0.0096), and *de novo* AD inheritance (aOR = **2.93**, 95% CI 1.36–6.29, *p* = 0.0059) each remained strong independent predictors, whereas early-life onset (≤12 mo) showed no independent effect (aOR = 0.64, *p* = 0.233).

**Table 2.** Multivariable maximum-likelihood logistic regression models predicting biophysical Gain-of-Function (Model A), Mechanism-Guided Precision Therapy (Model B), and Explicit Drug-Contraindication Alerts (Model C) across Release v2.4 (*N* = 300). Bold values indicate two-sided Wald *p* < 0.05. AUC, area under the receiver operating characteristic curve; LRT, likelihood-ratio test; *R*^*2*^, McFadden pseudo-*R*^*2*^.

| **Model & Predictor** | **Adjusted OR (95% CI)** | **Wald *z*** | **Wald *p*-value** | **Model Performance** |
|---|---|---|---|---|
| **Model A: Gain-of-Function** — Ion Channel Class | **8.29 (4.28–16.04)** | 6.28 | **3.45 × 10<sup>-10</sup>** | LRT χ<sup>2</sup> = 103.99 (*p* = 1.39 × 10<sup>-21</sup>); *R*<sup>2</sup> = 0.310; 5-fold CV AUC = **0.847** |
| Missense Consequence | **14.71 (1.92–112.41)** | 2.59 | **0.0096** |  |
| De novo AD Inheritance | **2.93 (1.36–6.29)** | 2.75 | **0.0059** |  |
| Early-Life Onset (≤12 mo) | 0.64 (0.30–1.34) | -1.19 | 0.2328 |  |
| **Model B: Mechanism-Guided Therapy** — Ion Channel Class | **2.51 (1.29–4.88)** | 2.71 | **0.0068** | LRT χ<sup>2</sup> = 70.20 (*p* = 3.73 × 10<sup>-13</sup>); *R*<sup>2</sup> = 0.169; 5-fold CV AUC = **0.735** |
| Mito., Metabolic & PME Class | **3.72 (1.79–7.74)** | 3.52 | **0.0004** |  |
| mTOR & GATOR1 Pathway | **12.65 (3.68–43.53)** | 4.03 | **5.70 × 10<sup>-5</sup>** |  |
| Recurrent Hotspot (n ≥ 10 cases) | **2.40 (1.24–4.62)** | 2.61 | **0.0090** |  |
| Gain-of-Function Mechanism | **2.68 (1.34–5.40)** | 2.77 | **0.0056** |  |
| Early-Life Onset (≤12 mo) | **3.10 (1.75–5.49)** | 3.87 | **0.0001** |  |
| **Model C: Drug-Contraindication Alert** — Mito., Metabolic & PME Class | 1.86 (0.84–4.13) | 1.52 | 0.1280 | LRT χ<sup>2</sup> = 49.33 (*p* = 6.41 × 10<sup>-9</sup>); *R*<sup>2</sup> = 0.149; 5-fold CV AUC = **0.733** |
| Ion Channel Class | **2.91 (1.35–6.24)** | 2.73 | **0.0063** |  |
| LoF / Haploinsufficiency | 1.28 (0.60–2.72) | 0.63 | 0.5287 |  |
| Myoclonic Seizure Semiology | **6.33 (3.05–13.15)** | 4.95 | **7.36 × 10<sup>-7</sup>** |  |
| Febrile / Fever-Sensitive Seizures | 0.87 (0.39–1.95) | -0.34 | 0.7317 |  |
| Recurrent Hotspot (n ≥ 10 cases) | 1.54 (0.77–3.09) | 1.22 | 0.2237 |  |

**Figure 4.**
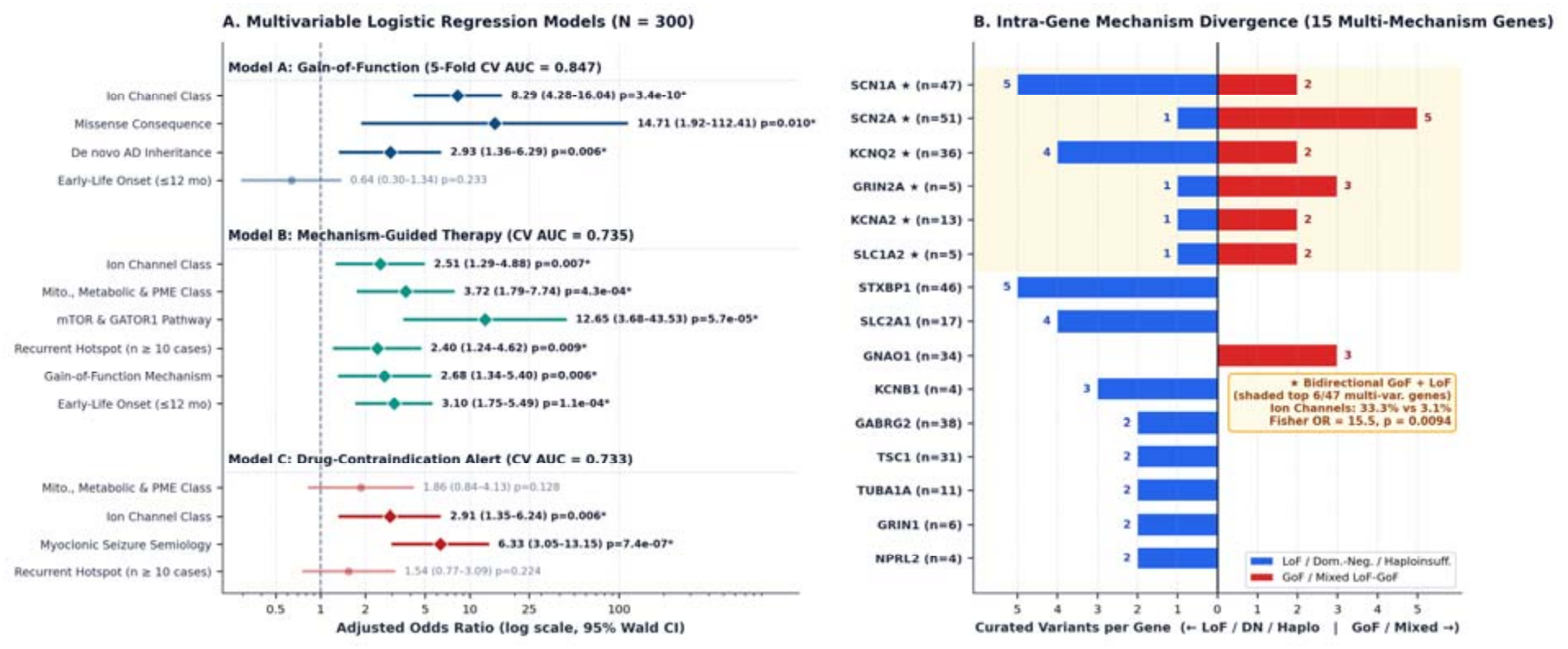
Multivariable logistic regression modeling and intra-gene bidirectional mechanism divergence. **(A)** Forest plot of adjusted odds ratios (log scale, 95% Wald CIs) and stratified 5-fold cross-validated AUCs for Model A (Gain-of-Function, CV AUC = 0.847), Model B (Mechanism-Guided Therapy, CV AUC = 0.735), and key predictors from Model C (Drug-Contraindication Alert, CV AUC = 0.733; myoclonic semiology aOR = 6.33, *p* = 7.36 × 10^−7^). **(B)** Diverging bar chart of all 15 multi-mechanism genes showing LoF/DN/Haploinsufficiency (blue) versus GoF/Mixed (red) variant counts; shaded stars denote the 6 bidirectional GoF + LoF genes (15.5-fold ion-channel enrichment, Fisher’s *p* = 0.0094).

**Model B (Mechanism-Guided Precision Therapy, Tiers 1A–1B)** demonstrated that **all six predictors** contributed independently to therapeutic actionability (LRT *χ*^*2*^ = 70.20, *p* = 3.73 × 10^−13^, **5-fold CV AUC = 0.735**): mTOR/GATOR1 pathway (aOR = **12.65**, *p* = 5.70 × 10^−5^), Mitochondrial/Metabolic/PME class (aOR = **3.72**, *p* = 0.0004), early-life onset ≤12 mo (aOR = **3.10**, *p* = 0.0001), GoF mechanism (aOR = **2.68**, *p* = 0.0056), ion-channel class (aOR = **2.51**, *p* = 0.0068), and recurrent clinical hotspot status n ≥ 10 (aOR = **2.40**, p = 0.0090). Crucially, **Model C (Explicit Drug-Contraindication Aler**t; LRT *χ*^*2*^ = 49.33, *p* = 6.41 × 10^−9^, **5-fold CV AUC = 0.733**) identified **myoclonic seizure semiology** as the single strongest independent bedside predictor of ASM exacerbation or toxicity risk (**aOR = 6.33**, 95% CI 3.05–13.15, *p* = 7.36 × 10^−7^), alongside ion-channel localization (**aOR = 2.91**, *p* = 0.0063).

To quantify why variant-level biophysical annotation cannot be inferred from gene symbols alone, we analyzed intra-gene mechanistic heterogeneity across all 47 multi-variant genes (**Figure 4B, Supplementary Table S8**). Nearly one-third (15/47, **31.9%**) harbored multiple distinct biophysical mechanisms, and **6/47 (12.8%)** displayed direct **bidirectional GoF + LoF/dominant-negative opposition** within the exact same gene: *SCN1A, SCN2A, KCNQ2, GRIN2A, KCNA2*, and the astrocytic glutamate transporter *SLC1A2*. Strikingly, bidirectional GoF/LoF opposition was **15.5-fold enriched** among multi-variant ion-channel genes relative to non-channel multi-variant genes: **33.3% (5/15)** versus **3.1% (1/32)** (Fisher’s exact *p* = 0.0094).

### 3.7 FDR-Controlled Electroclinical Biomarker Enrichment and Structural Domain Localization

Systematic two-sided Fisher enrichment testing across 162 molecular-class × electroclinical-biomarker pairs (9 classes × 18 seizure, EEG, and MRI features) identified 26 statistically significant associations after Benjamini–Hochberg FDR correction (*q* < 0.05; Figure 5A; complete 26-pair table in Supplementary Table S9). The strongest positive molecular-class biomarkers quantitatively benchmark core clinical neurology heuristics: *mTOR & GATOR1* Pathway variants show massive enrichment for structural malformations of cortical development/tubers (86.4% vs. 10.4%, OR = 54.38, *q* = 3.95 × 10^−12^) alongside marked depletion of myoclonic seizures (4.5% vs. 56.8%, OR = 0.04, *q* = 6.12 × 10^−5^) and diffuse atrophy (4.5% vs. 48.2%, OR = 0.05, *q* = 6.93 × 10^−4^); *Mitochondrial, Metabolic & PME* variants are strongly enriched for myoclonic seizures (92.2% vs. 45.0%, OR = 14.37, *q* = 7.06 × 10^−9^), giant somatosensory evoked potentials (13.7% vs. 0.4%, OR = 39.45, *q* = 6.45 × 10^−4^), basal ganglia/thalamic or MR-spectroscopy metabolic signal abnormalities (37.3% vs. 9.6%, OR = 5.57, *q* = 1.69 × 10^−4^), and photoparoxysmal EEG responses (21.6% vs. 4.0%, OR = 6.57, *q* = 0.0027); Voltage-Gated Na+ Channels (95.5% vs. 58.6%, OR = 14.82, *q* = 0.0066) and *Ligand-Gated Ion Channels* (89.7% vs. 58.3%, OR = 6.20, *q* = 0.0085) are strongly enriched for initially normal brain MRI; *Ligand-Gated Ion Channels* are selectively enriched for sleep-potentiated/ESES EEG signatures (27.6% vs. 5.5%, OR = 6.50, *q* = 0.0084, anchored by GRIN2A and GABA_A_ subunits); and Chromatin & Neurodevelopmental variants show significant enrichment for absence/atypical absence seizures (56.1% vs. 25.1%, OR = 3.81, *q* = 0.0030).

**Figure 5.**
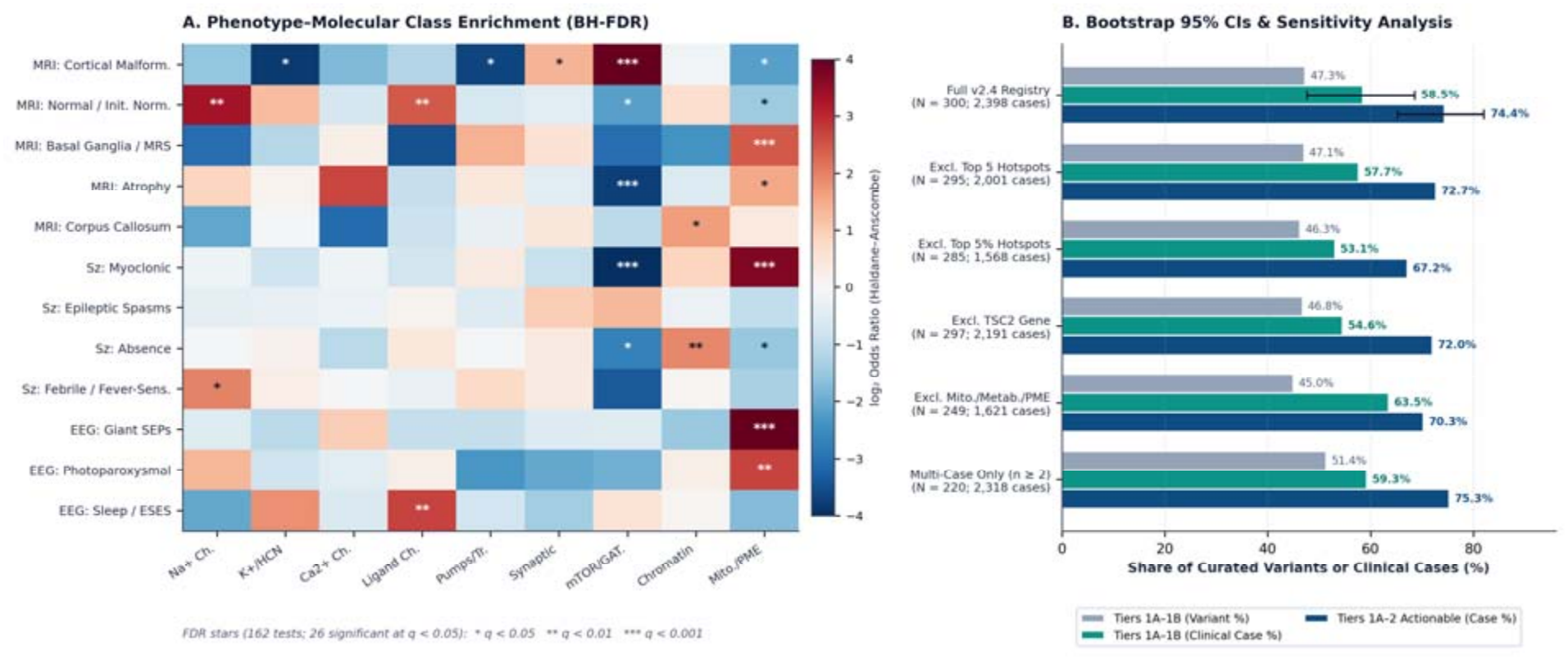
FDR-adjusted electroclinical biomarker enrichment and sensitivity robustness of precision actionability. **(A)** Heatmap of Haldane–Anscombe log_2_ odds ratios across 12 key MRI, seizure, and EEG biomarkers × 9 molecular classes, with Benjamini–Hochberg FDR significance stars (∗ *q* < 0.05, ∗∗ *q* < 0.01, ∗∗∗ *q* < 0.001; 26/162 tested pairs FDR-significant). **(B)** Comparison of unweighted variant share (gray) versus case-weighted Tier 1A–1B (teal) and Tier 1A–2 (navy) precision actionability across the full registry (with 10,000-iteration bootstrap 95% CIs) and five hotspot-trimmed/leave-one-class-out sensitivity scenarios.

Structural protein-domain mapping across all 300 variants (**Supplementary Table S10**) further clarified motif-level functional architecture. Within ion channels, pure GoF mechanisms were similarly elevated across S4 voltage sensors (68.0%, 17/25; 72.0% early onset), pore/S5–S6/M2–M3 gates (62.2%, 23/37; 73.0% early onset), and cytosolic C/N-terminal regulatory/NAD^+^-gating domains (62.5%, 10/16; e.g., *KCNT1 RCK* and *SCN2A* C-terminal tail), whereas extracellular ligand-binding and gating linkers showed predominantly LoF/dominant-negative mechanisms (69.2% non-GoF vs. 30.8% GoF). Outside ion channels, catalytic/enzymatic cores (*n* = 61) and transmembrane transport cores (*n* = 37) achieved high mechanism-guided therapy rates (57.4% and 51.4%, respectively) despite low GoF (<9%), whereas chromatin/DNA-binding domains (*n* = 14) exhibited the lowest early-life onset (21.4%) and lowest targeted-therapy rate (14.3%).

### 3.8 Bootstrap Uncertainty Quantification and Hotspot-Trimmed Sensitivity Analyses

Because recurrent clinical hotspots heavily influence case-weighted proportions, we performed 10,000 non-parametric bootstrap resamples alongside five stringent exclusion sensitivity analyses (**Figure 5B, Supplementary Table S11**). Across 10,000 resamples, case-weighted precision-medicine actionability remained tightly bounded above unweighted variant shares: Tiers 1A–1B covered **58.5%** (95% CI 47.6%–68.6%) of clinical cases, and combined Tiers 1A–2 covered **74.4%** (95% CI 65.3%–82.1%). Crucially, variant-to-case amplification persisted under every sensitivity perturbation: excluding the top 5 recurrent hotspots (*N* = 295; 2,001 cases) yielded 57.7% Tier 1A–1B and 72.7% Tier 1A–2 case coverage; excluding the top 5% of variants (*N* = 285; 1,568 cases) retained 53.1% Tier 1A–1B and 67.2% Tier 1A–2 coverage; excluding the entire *TSC2* gene (*N* = 297) yielded 54.6% and 72.0%; excluding the entire *Mitochondrial, Metabolic & PME* class (*N* = 249) actually increased Tier 1A–1B case share to 63.5% (70.3% Tiers 1A–2); and restricting to multi-case variants (*n* ≥ 2; *N* = 220) yielded 59.3% and 75.3%. These sensitivity checks confirm that high clinical actionability across Release v2.4 reflects broad cross-pathway architecture rather than distortion by any single hotspot gene or molecular class.

## 4. Discussion

### 4.1 Positioning Relative to Existing Epilepsy and Clinical Genomic Databases

The Karagöl Research Epilepsy Mutations Database complements large-scale variant assertion archives and gene-level catalogs by occupying the cross-pathway mechanistic and clinical-phenotyping niche (**Supplementary Table S12**). While ClinVar and HGMD aggregate millions of assertions without systematic biophysical direction-of-effect, electroclinical trajectories, or ASM safety rules, and channel-specific portals (SCN-Portal, GRINdb) omit the 69.7% of non-channel monogenic epilepsy variants, Release v2.4 unifies structured biophysics, ILAE semiology, verifiable patient counts, precision-therapy directives, and open CC BY 4.0 exports across all nine major epilepsy pathways.

### 4.2 Translational Implications for Variant Interpretation and Bedside Epilepsy Care

Our expanded multivariable, FDR-biomarker, and sensitivity analyses establish four clinically actionable principles. First, multivariable genomic priors predict biophysical direction-of-effect with high accuracy (5-fold CV AUC = 0.847), yet the 15.5-fold enrichment of bidirectional GoF/LoF opposition inside multi-variant ion-channel genes (33.3% vs. 3.1%) proves that gene-level reporting alone is unsafe for channelopathies—variant-specific biophysical lookup is mandatory before prescribing SCBs or channel modulators in *SCN1A, SCN2A, KCNQ2, KCNA2, GRIN2A, or SLC1A2*. Second, myoclonic seizure semiology is the single strongest independent bedside red flag for ASM contraindication risk (aOR = 6.33, *p* = 7.36 × 10^−7^), capturing both SCB-induced myoclonic worsening in *SCN1A/GABA*ergic/*PME* syndromes (38 alerts) and catastrophic valproate hepatotoxicity in *POLG* and mitochondrial epilepsies (11 alerts). Third, MRI-negative pediatric epilepsy strongly signals an underlying channelopathy (83.5% initially normal MRI; OR = 4.74, *p* = 9.14 × 10^−8^), whereas cortical malformations overwhelmingly point to mTOR/GATOR1 signaling (86.4%, OR = 54.38) and giant SEPs/basal-ganglia MRS abnormalities point to mitochondrial/metabolic/PME etiologies. Fourth, nearly three-quarters (74.4%, 95% CI 65.3%– 82.1%) of documented clinical cases reside in actionable Tier 1A–2 variants, a result that remains ≥67% across every hotspot-trimmed and leave-one-class-out sensitivity test.

### 4.3 Strengths, Limitations, and Future Roadmap

Strengths of Release v2.4 include 100% PubMed/DOI verification across 362 unique publications, harmonized HGVS/RefSeq/UniProt sequence coordinates, explicit patient-level case provenance, balanced 9-class pathway coverage, rigorous multivariable and bootstrap validation, and open CC BY 4.0 FAIR exports. Limitations warrant transparent acknowledgment: (i) 300 curated variants constitute a high-confidence benchmark atlas rather than an exhaustive catalog of all reported epilepsy alleles; (ii) literature-derived `reportedCases` values reflect published ascertainment and founder-cohort reporting bias (Spearman *ρ* = −0.171 with year) rather than unbiased population incidence; (iii) precision-therapy directives synthesize evidence ranging from randomized controlled trials to off-label mechanistic series and are intended strictly for research and clinical decision support; and (iv) formal ACMG/AMP/ClinGen Epilepsy VCEP evidence codes are not yet itemized per record. Release v3.0 will expand beyond 500 curated variants, integrate ClinGen VCEP criteria, map missense hotspots onto 3D AlphaFold3/cryo-EM structures, expose a public REST API, and institute biannual versioned DOI snapshots.

## 5. Declarations and Compliance Statements (medRxiv / ICMJE)

### 5.1 Ethics Approval and Consent to Participate

This study exclusively synthesizes previously published, publicly available, de-identified aggregate clinical and molecular genetic data extracted from peer-reviewed biomedical publications indexed in PubMed/MEDLINE. No new human subjects research, prospective patient enrollment, clinical intervention, or access to private medical records was conducted; accordingly, institutional review board (IRB) / ethics committee approval and individual informed consent were not required and are formally exempt.

### 5.2 Patient Privacy and De-Identification Statement

No unpublished clinical cases, individual patient identifiers, hospital medical record numbers, dates of birth, family/pedigree codes, or potentially identifying indirect patient attributes are included in this manuscript, the Supplementary Material, or the online database. All case counts represent aggregate published totals linked strictly to peer-reviewed PubMed citations.

### 5.3 Clinical Trial Registration

Not applicable; this study is a literature-curated biomedical database resource and secondary quantitative analysis, not a prospective clinical trial.

### 5.4 Reporting Guidelines

Database construction and reporting adhere to the FAIR (Findable, Accessible, Interoperable, Reusable) Guiding Principles for scientific data management and transparent medRxiv/ICMJE curation reporting standards (Supplementary Table S13).

### 5.7 Data and Code Availability

All data analyzed in this study are openly and freely accessible without registration at https://www.karagolresearch.com/epilepsy-mutations under a Creative Commons Attribution 4.0 International (CC BY 4.0) license, with one-click export in CSV, TSV, JSON, BibTeX, and Markdown/YAML formats. The complete 300-variant registry, 213-gene catalog, 362-reference master bibliography, 184-entry precision-therapy matrix, and extended statistical tables are provided in the accompanying Supplementary Material (**Supplementary Note 1; Supplementary Figures S1–S3; Supplementary Tables S1–S13**). All Python analysis and figure-generation scripts (`analyze_dataset.py`, `run_additional_analyses.py`, `generate_figures.py`, `generate_additional_figures.py`) are fully reproducible from the exported Release v2.4 JSON snapshot.

### 5.8 Author Contributions (CRediT Taxonomy)

Authors contributed equally. *Alper Karagöl, M*.*D*. and *Taner Karagöl, M*.*D*. equally contributed to Conceptualization, Methodology, Data Curation, Clinical Phenotyping Validation, Formal Analysis, Visualization, Writing – Original Draft, and Writing – Review & Editing. Both authors reviewed and verified all code, analyses, outputs, references, and text, and approved the final manuscript.

### 5.9 Use of Artificial Intelligence

An AI assistant (Claude Opus 5.5; Anthropic) was used in the preparation of this work: to propose the analysis design; to write, streamline and test the analysis code, adapted from the authors’ companion analysis, and its internal validation tests; to identify references and to check them, and the dates of interventions and data releases, against primary sources; to draft and language-edit the manuscript; and to assemble the tables and figures from the analysis outputs. It was not used to generate or alter the study data, and all results come from the analysis code run on the public data. The authors conceived the study, reviewed and verified the analysis plan and all code, analyses, outputs, references and text, and take full responsibility for the content.

## Data Availability

All data analyzed in this study are openly and freely accessible without registration at https://www.karagolresearch.com/epilepsy-mutations under a Creative Commons Attribution 4.0 International (CC BY 4.0) license, with one-click export in CSV, TSV, JSON, BibTeX, and Markdown/YAML formats. The complete 300-variant registry, 213-gene catalog, 362-reference master bibliography, 184-entry precision-therapy matrix, and extended statistical tables are provided in the accompanying Supplementary Material (Supplementary Note 1; Supplementary Figures S1-S3; Supplementary Tables S1-S13). All Python analysis and figure-generation scripts (analyze_dataset.py, run_additional_analyses.py, generate_figures.py, generate_additional_figures.py) are fully reproducible from the exported Release v2.4 JSON snapshot.

