## Supplementary for "Epilepsy Mutations Database: A Clinically Phenotyped, Mechanistically Annotated, and Precision-Therapeutic Resource for Monogenic Epilepsies"

**Supplementary Note 1: Curation Protocol, Schema Standards, and QA Audit**

**1.1 Literature Verification & Provenance:** Every curated record (KRE-001–KRE-300) was manually verified against peer-reviewed PubMed/MEDLINE literature (1992–2026) to confirm (a) human clinical pathogenicity in an epilepsy or DEE phenotype, (b) canonical RefSeq transcript (NM_*), UniProt accession, and HGVS cDNA/protein coordinates, (c) valid primary pmid and doi (plus optional secondaryRef), and (d) explicit variant-specific affected individual count (reportedCases ≥ 1) tied to an auditable caseCountBasis statement.

**1.2 Deterministic Actionability & Safety Classifier:** Implemented reproducibly in analyze_dataset.py and run_additional_analyses.py across four non-overlapping tiers: Tier 1A (approved/guideline mechanism-targeted therapies), Tier 1B (literature-supported repurposed targeted modulators, metabolic cofactor/bypass regimens, or targeted surgical/neuromodulation interventions), Tier 2 (explicit drug-avoidance/toxicity contraindications without a single targeted modulator), and Tier 3 (empirical broad-spectrum ASMs). Drug-exacerbation warnings (avoid, contraindicated, worsens, exacerbates, aggravates, precipitates) were independently flagged across all 300 variants, including 38 SCB-avoidance and 11 valproate-contraindication alerts.

**1.3 Quality Assurance Audit:** Automated validation confirmed 0 duplicate IDs (KRE-001–KRE-300 contiguous), 0 duplicate (gene, hgvsP) tuples, 100% populated metadata fields, exact sum of 2,398 documented clinical cases, and 362 unique PubMed-verified citations.

**Supplementary Figures (S1–S3)**

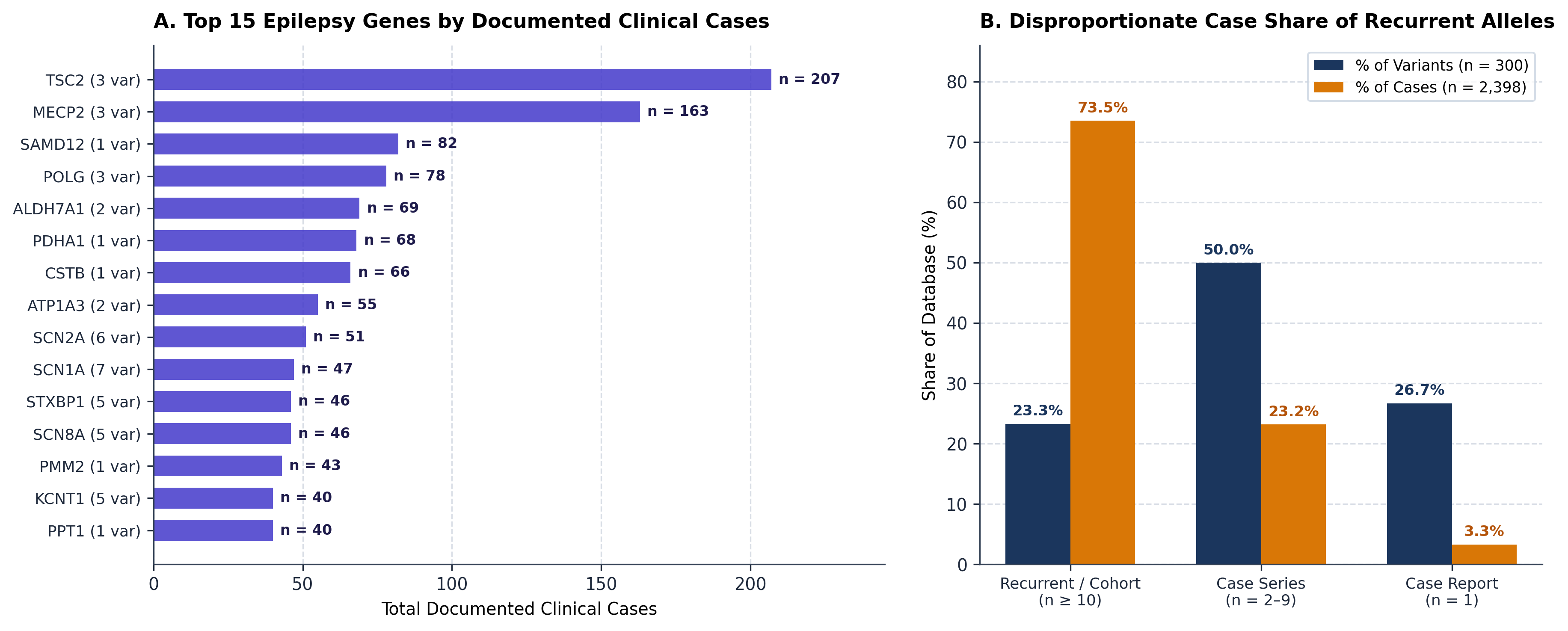

**Supplementary Figure S1. Gene-level clinical case burden and evidence-tier concentration across Release v2.4.** **(A)** Top 15 epilepsy genes ranked by total documented clinical cases across curated variants (top 10 genes = 36.9% of all 2,398 cases; gene-level Gini = 0.683). **(B)** Variant share versus clinical case share across the three evidence tiers: recurrent/cohort variants (*n* ≥ 10; 23.3% of variants) account for 73.5% (1,762/2,398) of all documented clinical cases.

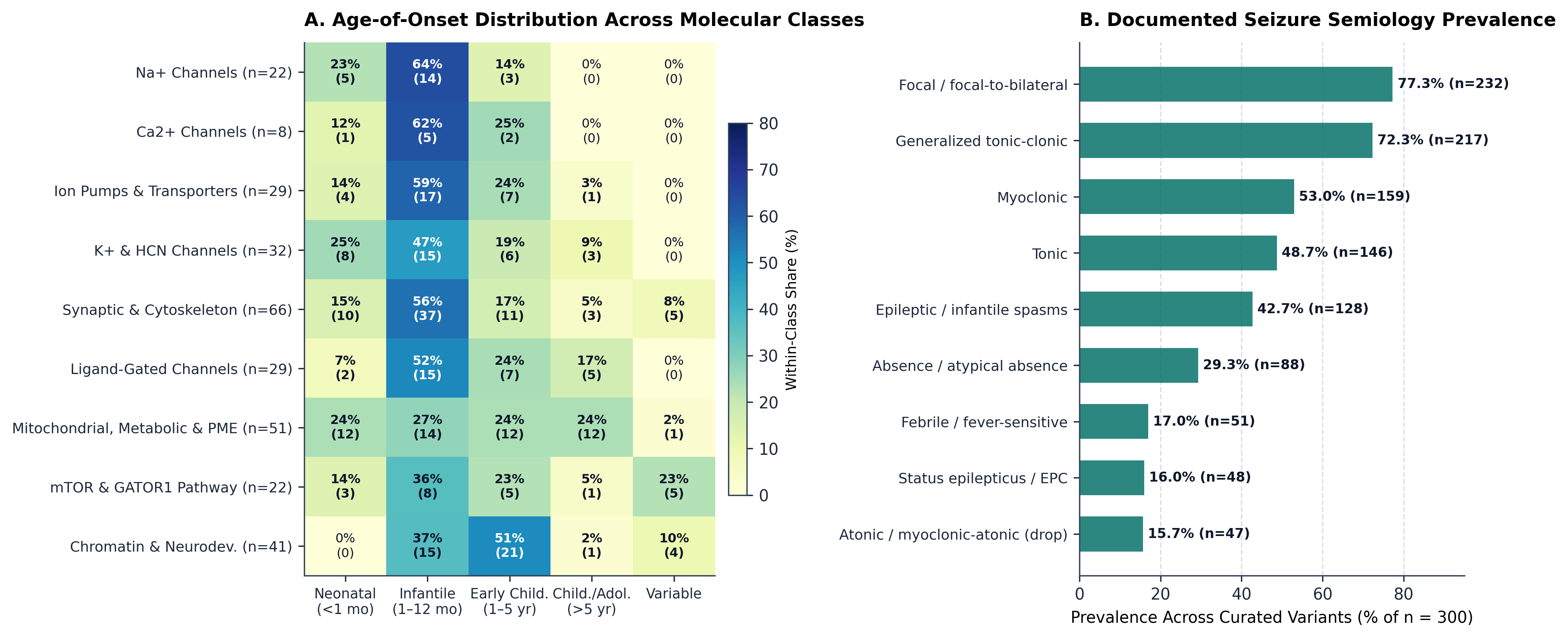

**Supplementary Figure S2. Electroclinical onset architecture and ILAE seizure semiology landscape across Release v2.4.** **(A)** Row-normalized heatmap of standardized age-of-onset bands across all nine molecular classes, demonstrating >70% neonatal/infantile onset across voltage-gated Na^+^, Ca^2+^, K^+^/HCN channels, ion pumps/transporters, and synaptic complexes. **(B)** Prevalence of major ILAE-aligned seizure semiologies across all 300 curated variants (non-mutually exclusive per variant).

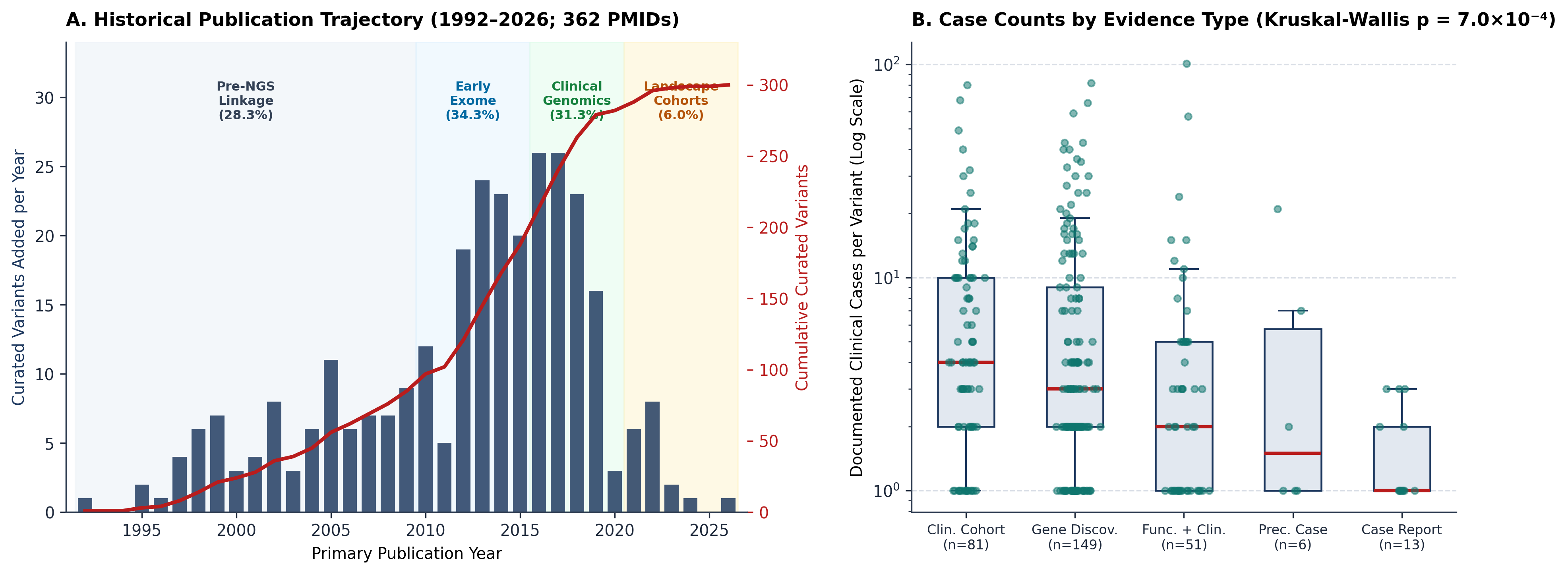

**Supplementary Figure S3. Longitudinal discovery trajectory (1992–2026) and clinical evidence profiles by study design.** **(A)** Annual count of curated pathogenic variants (bars) and cumulative variant growth (line) across four genomic eras (Spearman *ρ* = −0.171, *p* = 0.0030 between publication year and case count). **(B)** Log-scale distribution of variant-specific documented clinical cases stratified by primary study design (Kruskal–Wallis *H* = 19.26, *p* = 6.99 × 10^−4^).

**Supplementary Table S1: Complete Curated Registry of All 300 Pathogenic Epilepsy Variants (KRE-001–KRE-300)**

Complete Release v2.4 registry containing all 300 peer-reviewed pathogenic variants across 213 genes and 2,398 documented clinical cases.

| **ID** | **Gene** | **HGVS Protein / cDNA** | **Molecular Class** | **Syndrome** | **Inh.** | **Mech.** | **Onset Band** | **Cases** | **Precision Therapy & Contraindication Summary** | **PMID (Year)** |
| --- | --- | --- | --- | --- | --- | --- | --- | --- | --- | --- |
| **KRE-001** | ***SCN1A*** | p.Arg1648His (c.4943G>A) | Na+ Channel | GEFS+2 (Genetic Epilepsy with Febrile Seizure… | AD | LoF | Early Child. (1–5 yr) | 13 | Avoid sodium channel blockers (carbamazepine, phenytoin, lamotrigine) when Dravet-spectrum featur… | 10742094 (2000) |
| **KRE-002** | ***SCN1A*** | p.Thr875Met (c.2624C>T) | Na+ Channel | GEFS+2 (Genetic Epilepsy with Febrile Seizure… | AD | LoF | Early Child. (1–5 yr) | 13 | Valproate, clobazam, or topiramate; exercise caution with classical sodium channel blockers due t… | 10742094 (2000) |
| **KRE-003** | ***SCN1A*** | p.Arg1525Ter (c.4573C>T) | Na+ Channel | Dravet Syndrome (DEE6A / SMEI) | De novo AD | Haploinsuff. | Infantile (1–12 mo) | 2 | Contraindicated: Na+ channel blockers (carbamazepine, phenytoin, lamotrigine, oxcarbazepine). Fir… | 11349156 (2001) |
| **KRE-004** | ***SCN1A*** | p.Thr226Met (c.677C>T) | Na+ Channel | Early Infantile SCN1A Encephalopathy (DEE6B… | De novo AD | GoF | Infantile (1–12 mo) | 8 | Distinct from Dravet LoF: mechanistic gain-of-function may respond to cautious sodium channel blo… | 28794285 (2017) |
| **KRE-005** | ***SCN2A*** | p.Arg1882Gln (c.5645G>A) | Na+ Channel | DEE11 (Early-Onset Neonatal Epileptic Encepha… | De novo AD | GoF | Neonatal (<1 mo) | 10 | Early-onset (<3 mo) GoF SCN2A responds favorably to sodium channel blockers (high-dose phenytoin… | 28379373 (2017) |
| **KRE-006** | ***SCN2A*** | p.Ala263Val (c.788C>T) | Na+ Channel | Neonatal-Infantile Epilepsy / DEE11 with Epis… | De novo AD | GoF | Neonatal (<1 mo) | 14 | Sodium channel blockers (phenytoin, carbamazepine, oxcarbazepine) are typically effective for sei… | 28379373 (2017) |
| **KRE-007** | ***SCN2A*** | p.Arg853Gln (c.2558G>A) | Na+ Channel | Infantile Epileptic Spasms Syndrome (West Syn… | De novo AD | LoF | Infantile (1–12 mo) | 18 | Later-onset (>3 mo) LoF SCN2A generally responds poorly to or worsens with sodium channel blocker… | 28379373 (2017) |
| **KRE-008** | ***SCN8A*** | p.Asn1768Asp (c.5302A>G) | Na+ Channel | DEE13 (SCN8A Epileptic Encephalopathy) & SUDEP | De novo AD | GoF | Infantile (1–12 mo) | 1 | High-dose sodium channel blockers (oxcarbazepine, carbamazepine, phenytoin, lacosamide, cenobamat… | 22365152 (2012) |
| **KRE-009** | ***SCN8A*** | p.Arg1872Trp (c.5614C>T) | Na+ Channel | DEE13 (Severe Early-Onset SCN8A Encephalopath… | De novo AD | GoF | Infantile (1–12 mo) | 4 | Sodium channel blockers (phenytoin, carbamazepine, oxcarbazepine) often reduce seizure burden sub… | 25568300 (2015) |
| **KRE-010** | ***KCNQ2*** | p.Arg213Gln (c.638G>A) | K+ & HCN Channel | DEE7 (KCNQ2 Epileptic Encephalopathy) | De novo AD | Dom.-Neg. | Neonatal (<1 mo) | 1 | Sodium channel blockers (carbamazepine, oxcarbazepine, phenytoin) are first-line precision therap… | 22290698 (2012) |
| **KRE-011** | ***KCNQ2*** | p.Arg213Trp (c.637C>T) | K+ & HCN Channel | Self-Limited Familial Neonatal Epilepsy (SeLN… | AD | LoF | Neonatal (<1 mo) | 15 | Low-dose carbamazepine or phenobarbital during neonatal seizure period; seizures typically remit… | 23447547 (2013) |
| **KRE-012** | ***KCNQ2*** | p.Arg201Cys (c.601C>T) | K+ & HCN Channel | KCNQ2 GoF Encephalopathy with Neonatal Nonepi… | De novo AD | GoF | Neonatal (<1 mo) | 8 | Avoid Kv7 channel openers (which worsen GoF); standard Na+ channel blockers are typically less ef… | 28139826 (2017) |
| **KRE-013** | ***KCNQ3*** | p.Arg230His (c.689G>A) | K+ & HCN Channel | KCNQ3 GoF Neurodevelopmental Disorder with Sl… | De novo AD | GoF | Early Child. (1–5 yr) | 3 | Standard antiseizure regimens for sleep-activated discharges (e.g., clobazam, valproate, corticos… | 31187889 (2019) |
| **KRE-014** | ***KCNT1*** | p.Arg428Gln (c.1283G>A) | K+ & HCN Channel | Epilepsy of Infancy with Migrating Focal Seiz… | De novo AD | GoF | Neonatal (<1 mo) | 21 | Highly pharmacoresistant; ketogenic diet and potassium bromide show partial benefit. Off-label qu… | 23086389 (2012) |
| **KRE-015** | ***KCNT1*** | p.Arg474His (c.1421G>A) | K+ & HCN Channel | Epilepsy of Infancy with Migrating Focal Seiz… | De novo AD | GoF | Infantile (1–12 mo) | 7 | Ketogenic diet, potassium bromide, or clobazam; quinidine trials show mutation- and age-dependent… | 23086389 (2012) |
| **KRE-016** | ***KCNA2*** | p.Arg297Gln (c.890G>A) | K+ & HCN Channel | DEE32 (KCNA2 Gain-of-Function Encephalopathy… | De novo AD | GoF | Infantile (1–12 mo) | 7 | 4-Aminopyridine (4-AP, Kv1 channel blocker) demonstrated meaningful clinical improvement in seizu… | 25751627 (2015) |
| **KRE-017** | ***KCNA2*** | p.Pro405Leu (c.1214C>T) | K+ & HCN Channel | DEE32 (KCNA2 Loss-of-Function Focal / Sleep-A… | De novo AD | Dom.-Neg. | Infantile (1–12 mo) | 5 | Contraindicated: 4-aminopyridine (worsens LoF). Broad-spectrum ASMs (valproate, clobazam, levetir… | 25751627 (2015) |
| **KRE-018** | ***HCN1*** | p.Met243Arg (c.728T>G) | K+ & HCN Channel | DEE24 (Early Infantile Epileptic Encephalopat… | De novo AD | GoF | Infantile (1–12 mo) | 2 | Caution with Na+ channel blockers (lamotrigine/phenytoin may aggravate seizures in some HCN1 case… | 24747641 (2014) |
| **KRE-019** | ***HCN1*** | p.Ser272Pro (c.814T>C) | K+ & HCN Channel | DEE24 (Early Infantile Epileptic Encephalopat… | De novo AD | GoF | Infantile (1–12 mo) | 1 | Broad-spectrum ASMs (valproate, levetiracetam, benzodiazepines); avoid medications that exacerbat… | 24747641 (2014) |
| **KRE-020** | ***CACNA1A*** | p.Ala713Thr (c.2137G>A) | Ca2+ Channel | DEE42 (CACNA1A Early-Onset Epileptic Encephal… | De novo AD | GoF | Neonatal (<1 mo) | 2 | Broad-spectrum ASMs (levetiracetam, valproate, topiramate, lamotrigine); acetazolamide or flunari… | 27476654 (2016) |
| **KRE-021** | ***CACNA1A*** | p.Ser218Leu (c.653C>T) | Ca2+ Channel | Familial Hemiplegic Migraine 1 with Seizures… | AD | GoF | Early Child. (1–5 yr) | 3 | Head-trauma precautions; acetazolamide, verapamil, or topiramate for prophylaxis; rapid corticost… | 11409427 (2001) |
| **KRE-022** | ***GABRA1*** | p.Ala322Asp (c.965C>A) | Ligand-Gated Channel | Autosomal Dominant Juvenile Myoclonic Epileps… | AD | LoF | Child./Adol. (>5 yr) | 8 | GABAergic / broad-spectrum ASMs (valproate, levetiracetam, lamotrigine, clobazam); avoid carbamaz… | 11992121 (2002) |
| **KRE-023** | ***GABRG2*** | p.Arg82Gln (c.245G>A) | Ligand-Gated Channel | Childhood Absence Epilepsy & Febrile Seizures… | AD | LoF | Early Child. (1–5 yr) | 35 | Ethosuximide or valproate for absence seizures; note reduced benzodiazepine sensitivity experimen… | 11326275 (2001) |
| **KRE-024** | ***GABRB3*** | p.Asp120Asn (c.358G>A) | Ligand-Gated Channel | Lennox–Gastaut Syndrome / DEE43 | De novo AD | LoF | Infantile (1–12 mo) | 1 | GABA-enhancing and broad-spectrum therapies (valproate, clobazam, rufinamide, cannabidiol, ketoge… | 23934111 (2013) |
| **KRE-025** | ***GABRB3*** | p.Tyr302Cys (c.905A>G) | Ligand-Gated Channel | Lennox–Gastaut Syndrome / DEE43 | De novo AD | LoF | Infantile (1–12 mo) | 1 | Broad-spectrum / GABAergic ASMs (valproate, clobazam, lamotrigine, ketogenic diet); functional st… | 23934111 (2013) |
| **KRE-026** | ***GRIN2A*** | p.Asn615Lys (c.1845C>A) | Ligand-Gated Channel | Early-Onset Epileptic Encephalopathy (GRIN2A… | De novo AD | GoF | Infantile (1–12 mo) | 1 | NMDA open-channel blockers (memantine, dextromethorphan) have been explored as targeted therapy i… | 20890276 (2010) |
| **KRE-027** | ***GRIN2A*** | p.Leu812Met (c.2434C>A) | Ligand-Gated Channel | Early-Onset Epileptic Encephalopathy (GRIN2A… | De novo AD | GoF | Infantile (1–12 mo) | 1 | Landmark precision-medicine case: adjunctive memantine (NMDA channel blocker) significantly reduc… | 24763138 (2014) |
| **KRE-028** | ***GRIN2A*** | p.Pro552Arg (c.1655C>G) | Ligand-Gated Channel | Epilepsy-Aphasia Spectrum / Early-Onset DEE | De novo AD | GoF | Infantile (1–12 mo) | 1 | FDA-approved NMDA channel blockers (memantine) reduced excitotoxic charge transfer in vitro; stan… | 28099478 (2017) |
| **KRE-029** | ***GRIN2B*** | p.Asn615Ile (c.1844A>T) | Ligand-Gated Channel | West Syndrome / DEE27 (Infantile Epileptic Sp… | De novo AD | GoF | Infantile (1–12 mo) | 1 | Standard infantile spasms therapies (vigabatrin, ACTH/prednisolone); NMDA antagonists (memantine)… | 24272827 (2014) |
| **KRE-030** | ***CHRNA4*** | p.Ser280Phe (c.839C>T) | Ligand-Gated Channel | Sleep-Related Hypermotor Epilepsy (ADNFLE / S… | AD | GoF | Child./Adol. (>5 yr) | 21 | Carbamazepine or oxcarbazepine are classically effective first-line agents; transdermal nicotine… | 7550350 (1995) |
| **KRE-031** | ***SLC1A2*** | p.Gly82Arg (c.244G>A) | Pumps & Transporters | DEE41 (SLC1A2 / EAAT2 Epileptic Encephalopath… | De novo AD | Mixed LoF/GoF | Infantile (1–12 mo) | 2 | No approved targeted EAAT2 rescue therapy yet; avoid excitotoxicity-amplifying agents. Broad-spec… | 27476654 (2016) |
| **KRE-032** | ***SLC1A2*** | p.Leu85Pro (c.254T>C) | Pumps & Transporters | DEE41 (SLC1A2 / EAAT2 Epileptic Encephalopath… | De novo AD | Dom.-Neg. | Neonatal (<1 mo) | 2 | Pharmacoresistant early-onset DEE; empiric combinations including valproate, topiramate, clobazam… | 27476654 (2016) |
| **KRE-033** | ***SLC1A2*** | p.Pro289Arg (c.866C>G) | Pumps & Transporters | DEE41 (SLC1A2 / EAAT2 Epileptic Encephalopath… | De novo AD | Mixed LoF/GoF | Infantile (1–12 mo) | 1 | Broad-spectrum antiseizure regimens and supportive neurodevelopmental care; mechanistic parallel… | 30937933 (2019) |
| **KRE-034** | ***SLC1A3*** | p.Pro290Arg (c.869C>G) | Pumps & Transporters | Episodic Ataxia Type 6 (EA6) with Seizures &… | De novo AD | Mixed LoF/GoF | Early Child. (1–5 yr) | 1 | Acetazolamide may attenuate episodic ataxia attacks in some EA6 patients; standard ASMs (valproat… | 16116111 (2005) |
| **KRE-035** | ***SLC2A1*** | p.Arg126His (c.377G>A) | Pumps & Transporters | GLUT1 Deficiency Syndrome 1 (De Vivo Disease… | AD | LoF | Infantile (1–12 mo) | 5 | Ketogenic diet is the gold-standard precision metabolic therapy (provides ketone bodies as an alt… | 15622525 (2005) |
| **KRE-036** | ***SLC2A1*** | p.Arg333Trp (c.997C>T) | Pumps & Transporters | GLUT1 Deficiency Syndrome 1 (Classic Infantil… | AD | LoF | Infantile (1–12 mo) | 1 | Early initiation of classical or modified Atkins ketogenic diet is first-line precision therapy a… | 20129935 (2010) |
| **KRE-037** | ***SLC6A1*** | p.Ala288Val (c.863C>T) | Pumps & Transporters | Epilepsy with Myoclonic-Atonic Seizures (EMAt… | De novo AD | LoF | Early Child. (1–5 yr) | 2 | Valproate, ethosuximide, lamotrigine, and ketogenic diet are frequently effective for myoclonic-a… | 25865495 (2015) |
| **KRE-038** | ***STXBP1*** | p.Arg406His (c.1217G>A) | Synaptic & Cytoskeleton | DEE4 (Ohtahara Syndrome / STXBP1 Encephalopat… | De novo AD | LoF | Neonatal (<1 mo) | 20 | Levetiracetam (SV2A synaptic vesicle modulator), valproate, clobazam, and ketogenic diet are freq… | 18469812 (2008) |
| **KRE-039** | ***STXBP1*** | p.Cys180Tyr (c.539G>A) | Synaptic & Cytoskeleton | DEE4 (Early Infantile Epileptic Encephalopath… | De novo AD | LoF | Neonatal (<1 mo) | 1 | Levetiracetam, vigabatrin (for spasms), valproate, or ketogenic diet; early physical/communicatio… | 18469812 (2008) |
| **KRE-040** | ***SYNGAP1*** | p.Arg143Ter (c.427C>T) | Synaptic & Cytoskeleton | SYNGAP1 Encephalopathy (MRD5 / Eyelid Myoclon… | De novo AD | Haploinsuff. | Early Child. (1–5 yr) | 1 | Valproate and lamotrigine are the most commonly effective broad-spectrum agents for generalized m… | 30541864 (2019) |
| **KRE-041** | ***PRRT2*** | p.Arg217Profs*8 (c.649dupC) | Synaptic & Cytoskeleton | Self-Limited Familial Infantile Epilepsy (SeL… | AD | Haploinsuff. | Infantile (1–12 mo) | 15 | Remarkably responsive to low-dose sodium channel blockers (carbamazepine, oxcarbazepine) for both… | 22243967 (2012) |
| **KRE-042** | ***DNM1*** | p.Arg237Trp (c.709C>T) | Synaptic & Cytoskeleton | DEE31 (Infantile Spasms & Lennox–Gastaut Synd… | De novo AD | Dom.-Neg. | Infantile (1–12 mo) | 7 | Highly refractory; ketogenic diet, vigabatrin/ACTH for infantile spasms, clobazam, and valproate… | 25262651 (2014) |
| **KRE-043** | ***PCDH19*** | p.Asn340Ser (c.1019A>G) | Synaptic & Cytoskeleton | DEE9 (PCDH19 Girls-Clustering Epilepsy) | XL (Cell. Interf.) | LoF | Infantile (1–12 mo) | 2 | Clobazam, potassium bromide, and corticosteroids (pulse methylprednisolone during acute seizure c… | 19214208 (2009) |
| **KRE-044** | ***GNAO1*** | p.Gly203Arg (c.607G>A) | Synaptic & Cytoskeleton | DEE17 (Early-Onset Encephalopathy & Severe Hy… | De novo AD | GoF | Neonatal (<1 mo) | 25 | Tetrabenazine, clonidine, and deep brain stimulation (GPi-DBS) can be life-saving for hyperkineti… | 23993192 (2013) |
| **KRE-045** | ***DEPDC5*** | p.Arg487Ter (c.1459C>T) | mTOR & GATOR1 | Familial Focal Epilepsy with Variable Foci (F… | AD | Haploinsuff. | Variable | 3 | Sodium channel blockers (carbamazepine, oxcarbazepine, lacosamide) for focal seizures; epilepsy s… | 23542697 (2013) |
| **KRE-046** | ***TSC2*** | p.Arg611Gln (c.1832G>A) | mTOR & GATOR1 | Tuberous Sclerosis Complex 2 (Infantile Spasm… | AD | LoF | Infantile (1–12 mo) | 101 | Vigabatrin is first-line precision therapy for TSC-associated infantile spasms (including prevent… | 22903760 (2013) |
| **KRE-047** | ***TSC2*** | p.Arg1743Gln (c.5228G>A) | mTOR & GATOR1 | Tuberous Sclerosis Complex 2 (Classic TSC wit… | AD | LoF | Infantile (1–12 mo) | 49 | Vigabatrin for infantile spasms; everolimus (mTOR inhibitor) and cannabidiol approved for TSC-ass… | 17304050 (2007) |
| **KRE-048** | ***MTOR*** | p.Ser2215Phe (c.6644C>T) | mTOR & GATOR1 | Focal Cortical Dysplasia Type II (Intractable… | Somatic Mosaic | GoF | Early Child. (1–5 yr) | 2 | Focal surgical resection of the dysplastic lesion often yields seizure freedom; mTORC1 inhibitors… | 25799227 (2015) |
| **KRE-049** | ***CDKL5*** | p.Arg178Trp (c.532C>T) | Chromatin & NDD | CDKL5 Deficiency Disorder (CDD / DEE2) | XLD | LoF | Infantile (1–12 mo) | 8 | Ganaxolone (neuroactive steroid GABAA positive allosteric modulator) is FDA/EMA-approved specific… | 18790821 (2008) |
| **KRE-050** | ***CDKL5*** | p.Arg59Ter (c.175C>T) | Chromatin & NDD | CDKL5 Deficiency Disorder (CDD / DEE2) | XLD | LoF | Infantile (1–12 mo) | 5 | Ganaxolone (approved targeted therapy for CDD); vigabatrin/ketogenic diet/valproate frequently ut… | 22871751 (2013) |
| **KRE-051** | ***LGI1*** | p.Glu383Ala (c.1148A>C) | Synaptic & Cytoskeleton | Autosomal Dominant Lateral Temporal Epilepsy… | AD | LoF | Child./Adol. (>5 yr) | 3 | Generally pharmacoresponsive focal epilepsy; sodium channel blockers (carbamazepine, oxcarbazepin… | 11810107 (2002) |
| **KRE-052** | ***ALDH7A1*** | p.Glu427Gln (c.1279G>C) | Mito., Metabolic & PME | Pyridoxine-Dependent Epilepsy (PDE-ALDH7A1) | AR | LoF | Neonatal (<1 mo) | 59 | Lifelong pharmacologic pyridoxine (vitamin B6) rapidly arrests refractory neonatal seizures; adju… | 16491085 (2006) |
| **KRE-053** | ***SCN1B*** | p.Cys121Trp (c.363C>G) | Na+ Channel | GEFS+1 (Genetic Epilepsy with Febrile Seizure… | AD | LoF | Early Child. (1–5 yr) | 27 | Generally responsive to standard broad-spectrum ASMs (valproate, levetiracetam, clobazam); homozy… | 9697698 (1998) |
| **KRE-054** | ***KCNB1*** | p.Ser347Arg (c.1041C>A) | K+ & HCN Channel | DEE26 (KCNB1 Developmental and Epileptic Ence… | De novo AD | LoF | Infantile (1–12 mo) | 1 | Valproate, levetiracetam, clobazam, ACTH/steroids (for spasms), and ketogenic diet; avoid drugs t… | 25251459 (2014) |
| **KRE-055** | ***KCNB1*** | p.Gly379Arg (c.1135G>A) | K+ & HCN Channel | DEE26 (KCNB1 Epileptic Encephalopathy with Au… | De novo AD | Dom.-Neg. | Infantile (1–12 mo) | 1 | Broad-spectrum ASMs (valproate, clobazam, topiramate) and ketogenic diet; behavioral/autism devel… | 25251459 (2014) |
| **KRE-056** | ***KCNC1*** | p.Arg320His (c.959G>A) | K+ & HCN Channel | MEAK (Myoclonus Epilepsy and Ataxia due to Po… | De novo AD | Dom.-Neg. | Child./Adol. (>5 yr) | 16 | Valproate, clonazepam, levetiracetam, piracetam, and zonisamide/perampanel for disabling cortical… | 25401298 (2015) |
| **KRE-057** | ***KCNMA1*** | p.Asp434Gly (c.1301A>G) | K+ & HCN Channel | Generalized Epilepsy and Paroxysmal Nonkinesi… | AD | GoF | Early Child. (1–5 yr) | 13 | Ethosuximide or valproate for absence/generalized seizures; acetazolamide, benzodiazepines, or ps… | 15965478 (2005) |
| **KRE-058** | ***CACNA1E*** | p.Gly352Arg (c.1054G>A) | Ca2+ Channel | DEE69 (CACNA1E Developmental and Epileptic En… | De novo AD | GoF | Infantile (1–12 mo) | 9 | Topiramate (which inhibits R-type Cav2.3 channels in addition to AMPA/GABA targets) emerged as th… | 30343943 (2018) |
| **KRE-059** | ***GRIN1*** | p.Asp552Glu (c.1656C>A) | Ligand-Gated Channel | GRIN1-Related Neurodevelopmental Disorder wit… | De novo AD | LoF | Infantile (1–12 mo) | 2 | Broad-spectrum ASMs (levetiracetam, valproate, clobazam, vigabatrin for spasms); avoid NMDA antag… | 27164704 (2016) |
| **KRE-060** | ***GRIN1*** | p.Gly815Arg (c.2443G>A) | Ligand-Gated Channel | GRIN1 Epileptic Encephalopathy (NDMSBA) | De novo AD | Dom.-Neg. | Infantile (1–12 mo) | 4 | Broad-spectrum ASMs and ketogenic diet; supportive therapy for hyperkinetic movement disorder and… | 27164704 (2016) |
| **KRE-061** | ***CHRNB2*** | p.Val287Leu (c.859G>C) | Ligand-Gated Channel | ADNFLE3 / Sleep-Related Hypermotor Epilepsy (… | AD | GoF | Child./Adol. (>5 yr) | 8 | Carbamazepine or oxcarbazepine are highly effective first-line agents; lacosamide and topiramate… | 11062464 (2000) |
| **KRE-062** | ***ATP1A3*** | p.Asp801Asn (c.2401G>A) | Pumps & Transporters | Alternating Hemiplegia of Childhood (AHC) wit… | De novo AD | LoF | Infantile (1–12 mo) | 36 | Flunarizine (calcium-channel blocker) reduces duration and frequency of hemiplegic attacks; benzo… | 22842232 (2012) |
| **KRE-063** | ***ATP1A3*** | p.Glu815Lys (c.2443G>A) | Pumps & Transporters | Severe Alternating Hemiplegia of Childhood wi… | De novo AD | LoF | Infantile (1–12 mo) | 19 | Flunarizine prophylaxis plus aggressive early status epilepticus protocols (benzodiazepines, leve… | 22842232 (2012) |
| **KRE-064** | ***ATP1A2*** | p.Leu764Pro (c.2291T>C) | Pumps & Transporters | Familial Hemiplegic Migraine Type 2 (FHM2) wi… | AD | LoF | Child./Adol. (>5 yr) | 12 | Topiramate, valproate, acetazolamide, or flunarizine for dual migraine-seizure prophylaxis; avoid… | 12539047 (2003) |
| **KRE-065** | ***SLC13A5*** | p.Gly219Arg (c.655G>A) | Pumps & Transporters | DEE25 (SLC13A5 Citrate Transporter Epileptic… | AR | LoF | Neonatal (<1 mo) | 2 | Acetazolamide, GABAergic ASMs (phenobarbital, valproate, clobazam), and sodium channel blockers (… | 24954899 (2014) |
| **KRE-066** | ***SLC13A5*** | p.Thr227Met (c.680C>T) | Pumps & Transporters | DEE25 (SLC13A5 Citrate Transporter Epileptic… | AR | LoF | Neonatal (<1 mo) | 2 | GABA-enhancing ASMs (clobazam, valproate, phenobarbital), acetazolamide, and lamotrigine/carbamaz… | 24954899 (2014) |
| **KRE-067** | ***SLC25A22*** | p.Pro206Leu (c.617C>T) | Pumps & Transporters | DEE3 (Early Infantile Epileptic Encephalopath… | AR | LoF | Neonatal (<1 mo) | 4 | Highly pharmacoresistant; empiric broad-spectrum regimens (vigabatrin, phenobarbital, benzodiazep… | 15655767 (2005) |
| **KRE-068** | ***SLC35A2*** | p.Gln197Ter (c.589C>T) | Pumps & Transporters | MOGHE / Brain Somatic Nonlesional Intractable… | Somatic Mosaic | LoF | Infantile (1–12 mo) | 1 | Focal surgical resection of the epileptogenic zone yields favorable outcomes; oral D-galactose su… | 30584598 (2018) |
| **KRE-069** | ***SNAP25*** | p.Val48Phe (c.142G>T) | Synaptic & Cytoskeleton | SNAP25-Related Developmental and Epileptic En… | De novo AD | Dom.-Neg. | Infantile (1–12 mo) | 1 | Valproate, levetiracetam, lamotrigine, and clobazam; avoid agents that worsen generalized myoclon… | 25003006 (2013) |
| **KRE-070** | ***SNAP25*** | p.Ile67Asn (c.200T>A) | Synaptic & Cytoskeleton | SNAP25 Early-Onset Developmental and Epilepti… | De novo AD | Dom.-Neg. | Infantile (1–12 mo) | 1 | Broad-spectrum ASMs (levetiracetam, valproate, benzodiazepines); neuromuscular surveillance for m… | 33299146 (2021) |
| **KRE-071** | ***SPTAN1*** | p.Glu2207del (c.6619_6621delGAG) | Synaptic & Cytoskeleton | DEE5 (West Syndrome with Severe Cerebral Hypo… | De novo AD | Dom.-Neg. | Infantile (1–12 mo) | 1 | Infantile spasms typically refractory to ACTH/vigabatrin; empiric broad-spectrum ASMs (valproate… | 20493457 (2010) |
| **KRE-072** | ***SPTAN1*** | p.Arg2308_Met2309dup (c.6923_6928dup) | Synaptic & Cytoskeleton | DEE5 (West Syndrome with Severe Hypomyelinati… | De novo AD | Dom.-Neg. | Infantile (1–12 mo) | 1 | Broad-spectrum ASMs and ketogenic diet; early neuro-ophthalmologic and feeding/respiratory multid… | 20493457 (2010) |
| **KRE-073** | ***SYNJ1*** | p.Tyr888Cys (c.2663A>G) | Synaptic & Cytoskeleton | DEE53 (SYNJ1 Early-Onset Refractory Epileptic… | AR | LoF | Neonatal (<1 mo) | 2 | Refractory early-onset DEE; empiric broad-spectrum ASMs (valproate, levetiracetam, clobazam, keto… | 27591244 (2016) |
| **KRE-074** | ***SYNJ1*** | p.Arg258Gln (c.773G>A) | Synaptic & Cytoskeleton | PARK20 (Early-Onset Progressive Parkinsonism… | AR | LoF | Child./Adol. (>5 yr) | 2 | Generalized seizures typically respond to standard ASMs (valproate, levetiracetam); parkinsonism… | 23804563 (2013) |
| **KRE-075** | ***NPRL2*** | p.Arg34Ter (c.100C>T) | mTOR & GATOR1 | Familial Focal Epilepsy / Sleep-Related Hyper… | AD | Haploinsuff. | Child./Adol. (>5 yr) | 2 | Focal-epilepsy ASMs (carbamazepine, oxcarbazepine, lacosamide); evaluate with high-resolution 3T… | 26505888 (2016) |
| **KRE-076** | ***NPRL2*** | p.Leu105Pro (c.314T>C) | mTOR & GATOR1 | Familial Nocturnal Focal Epilepsy (FFEVF2) | AD | LoF | Variable | 2 | Sodium channel blockers (carbamazepine, oxcarbazepine, lamotrigine) for focal/nocturnal seizures… | 26505888 (2016) |
| **KRE-077** | ***NPRL3*** | p.Ser279Phefs*52 (c.835_836insT) | mTOR & GATOR1 | Familial Focal Epilepsy with Variable Foci Ty… | AD | Haploinsuff. | Variable | 2 | Focal ASMs (oxcarbazepine, carbamazepine, lacosamide); surgical resection strongly effective when… | 26505888 (2016) |
| **KRE-078** | ***TSC1*** | p.Arg509Ter (c.1525C>T) | mTOR & GATOR1 | Tuberous Sclerosis Complex 1 (TSC1 Epilepsy) | AD | Haploinsuff. | Infantile (1–12 mo) | 21 | Vigabatrin first-line for infantile spasms; everolimus (mTORC1 inhibitor) and cannabidiol approve… | 17304050 (2007) |
| **KRE-079** | ***PIK3CA*** | p.Glu545Lys (c.1633G>A) | mTOR & GATOR1 | Hemimegalencephaly (HME) / PIK3CA-Related Ove… | Somatic Mosaic | GoF | Neonatal (<1 mo) | 4 | Early functional hemispherotomy is the definitive surgical intervention for catastrophic HME epil… | 22729223 (2012) |
| **KRE-080** | ***PIK3CA*** | p.His1047Arg (c.3140A>G) | mTOR & GATOR1 | Hemimegalencephaly / Focal Cortical Dysplasia… | Somatic Mosaic | GoF | Neonatal (<1 mo) | 1 | Epilepsy surgery (hemispherotomy or focal resection) for refractory seizures; PI3K-alpha inhibiti… | 22729223 (2012) |
| **KRE-081** | ***POLG*** | p.Ala467Thr (c.1399G>A) | Mito., Metabolic & PME | Alpers-Huttenlocher Syndrome (AHS) & Mitochon… | AR | LoF | Early Child. (1–5 yr) | 13 | ABSOLUTE CONTRAINDICATION: Valproic acid / divalproex (precipitates rapid, often fatal fulminant… | 16545482 (2006) |
| **KRE-082** | ***POLG*** | p.Trp748Ser (c.2243G>C) | Mito., Metabolic & PME | Alpers-Huttenlocher Syndrome / MIRAS (Mitocho… | AR | LoF | Variable | 40 | STRICTLY AVOID VALPROATE (risk of irreversible acute hepatic failure). Manage focal/occipital sta… | 16040135 (2005) |
| **KRE-083** | ***PNPO*** | p.Arg229Trp (c.685C>T) | Mito., Metabolic & PME | Pyridoxal 5′-Phosphate-Dependent Neonatal Epi… | AR | LoF | Neonatal (<1 mo) | 2 | Lifelong oral pyridoxal 5′-phosphate (PLP, 30–60 mg/kg/day in divided doses) is life-saving preci… | 15800318 (2005) |
| **KRE-084** | ***EPM2A*** | p.Arg241Ter (c.721C>T) | Mito., Metabolic & PME | Lafora Disease (Progressive Myoclonus Epileps… | AR | LoF | Child./Adol. (>5 yr) | 25 | Antimyoclonic ASMs (valproate, levetiracetam, perampanel, clonazepam, zonisamide) and ketogenic d… | 9771710 (1998) |
| **KRE-085** | ***CSTB*** | p.0? (5′-UTR promoter expansion) (c.-21… | Mito., Metabolic & PME | Unverricht-Lundborg Disease (EPM1 / Baltic My… | AR | LoF | Child./Adol. (>5 yr) | 66 | Valproate, levetiracetam, piracetam, clonazepam, topiramate, and perampanel; strictly contraindic… | 8596935 (1996) |
| **KRE-086** | ***MECP2*** | p.Arg168Ter (c.502C>T) | Chromatin & NDD | Classic Rett Syndrome with Epilepsy | XLD | LoF | Early Child. (1–5 yr) | 43 | Valproate, lamotrigine, carbamazepine, and levetiracetam for epileptic seizures (always distingui… | 10508514 (1999) |
| **KRE-087** | ***MECP2*** | p.Thr158Met (c.473C>T) | Chromatin & NDD | Classic Rett Syndrome with High Epilepsy Prev… | XLD | LoF | Early Child. (1–5 yr) | 40 | Lamotrigine, valproate, levetiracetam, or carbamazepine; routine ECG monitoring for QTc prolongat… | 10508514 (1999) |
| **KRE-088** | ***FOXG1*** | p.Trp255Ter (c.765G>A) | Chromatin & NDD | FOXG1 Syndrome (Congenital Rett Variant with… | De novo AD | Haploinsuff. | Infantile (1–12 mo) | 1 | Valproate, levetiracetam, clobazam, and ACTH/vigabatrin for infantile spasms; targeted dyskinesia… | 18571142 (2008) |
| **KRE-089** | ***ARX*** | p.Ala144_Ala155dup (c.428_451dup24) | Chromatin & NDD | DEE1 (X-Linked Infantile Spasms Syndrome / IS… | XLR | LoF | Infantile (1–12 mo) | 33 | ACTH/prednisolone and vigabatrin for infantile spasms; broad-spectrum ASMs (valproate, benzodiaze… | 11889467 (2002) |
| **KRE-090** | ***WWOX*** | p.Arg54Ter (c.160C>T) | Chromatin & NDD | WOREE Syndrome (WWOX-Related Epileptic Enceph… | AR | LoF | Infantile (1–12 mo) | 3 | Highly pharmacoresistant; ketogenic diet, vigabatrin, valproate, and clobazam offer the best pall… | 25411427 (2015) |
| **KRE-091** | ***SCN3A*** | p.Ile875Thr (c.2624T>C) | Na+ Channel | DEE62 (SCN3A Early Infantile Epileptic Enceph… | De novo AD | GoF | Neonatal (<1 mo) | 2 | Sodium channel blockers (lacosamide, phenytoin, carbamazepine, oxcarbazepine) target persistent N… | 29466837 (2018) |
| **KRE-092** | ***KCNJ10*** | p.Arg65Pro (c.194G>C) | K+ & HCN Channel | EAST / SeSAME Syndrome (Epilepsy, Ataxia, Sen… | AR | LoF | Infantile (1–12 mo) | 4 | Standard ASMs (valproate, levetiracetam, carbamazepine) generally control seizures well; essentia… | 19420365 (2009) |
| **KRE-093** | ***KCNT2*** | p.Arg190His (c.569G>A) | K+ & HCN Channel | DEE57 (KCNT2 Developmental and Epileptic Ence… | De novo AD | GoF | Infantile (1–12 mo) | 1 | Quinidine directly blocks hyperactive KCNT2 GoF currents in vitro and achieved substantial seizur… | 29740868 (2018) |
| **KRE-094** | ***KCNH1*** | p.Ile494Val (c.1480A>G) | K+ & HCN Channel | Temple-Baraitser / Zimmermann-Laband Syndrome… | De novo AD | GoF | Early Child. (1–5 yr) | 3 | Broad-spectrum ASMs (valproate, levetiracetam, clobazam, lamotrigine); investigational Kv10.1 blo… | 25420144 (2015) |
| **KRE-095** | ***CACNA1G*** | p.Ala961Thr (c.2881G>A) | Ca2+ Channel | LIAS / Childhood-Onset Cerebellar Atrophy wit… | De novo AD | GoF | Early Child. (1–5 yr) | 3 | T-type calcium channel antagonists (ethosuximide, zonisamide) represent mechanistically rational… | 29878067 (2018) |
| **KRE-096** | ***GABRB2*** | p.Thr287Pro (c.859A>C) | Ligand-Gated Channel | DEE92 / Early Myoclonic Encephalopathy (GABRB… | De novo AD | Dom.-Neg. | Neonatal (<1 mo) | 1 | GABAergic enhancers (clobazam, clonazepam, phenobarbital, vigabatrin, valproate) and ketogenic di… | 27789573 (2017) |
| **KRE-097** | ***GABRA5*** | p.Val294Leu (c.880G>C) | Ligand-Gated Channel | DEE79 (GABRA5 Developmental and Epileptic Enc… | De novo AD | Mixed LoF/GoF | Infantile (1–12 mo) | 1 | Broad-spectrum ASMs (valproate, clobazam, levetiracetam, topiramate) and ketogenic diet; avoid ne… | 29961870 (2018) |
| **KRE-098** | ***GRIN2D*** | p.Val667Ile (c.1999G>A) | Ligand-Gated Channel | DEE46 (GRIN2D Developmental and Epileptic Enc… | De novo AD | GoF | Infantile (1–12 mo) | 2 | PRECISION THERAPY: Uncompetitive NMDA receptor channel blockers — oral memantine (and ketamine/ma… | 27616483 (2016) |
| **KRE-099** | ***GRIA2*** | p.Ala643Val (c.1928C>T) | Ligand-Gated Channel | NEDLIB / GRIA2 Gain-of-Function Developmental… | De novo AD | GoF | Infantile (1–12 mo) | 1 | PRECISION THERAPY: Perampanel (non-competitive AMPA receptor negative allosteric modulator) compl… | 36161652 (2022) |
| **KRE-100** | ***CHRNA2*** | p.Ile279Asn (c.836T>A) | Ligand-Gated Channel | ADNFLE4 / SHE4 (Sleep-Related Hypermotor Epil… | AD | GoF | Child./Adol. (>5 yr) | 10 | Carbamazepine or oxcarbazepine (first-line sodium channel blockers that also modulate neuronal nA… | 16826524 (2006) |
| **KRE-101** | ***SYN1*** | p.Gln555Ter (c.1663C>T) | Synaptic & Cytoskeleton | EPILX1 (X-Linked Reflex / Bathing Epilepsy wi… | XLR | LoF | Variable | 10 | Trigger avoidance/behavioral adjustment (water temperature modulation for bathing/showering refle… | 21441551 (2011) |
| **KRE-102** | ***STX1B*** | p.Gly226Arg (c.676G>C) | Synaptic & Cytoskeleton | GEFSP9 (STX1B Fever-Associated Epileptic Ence… | De novo AD | LoF | Early Child. (1–5 yr) | 1 | Broad-spectrum ASMs (valproate, levetiracetam, clobazam, ethosuximide) and aggressive antipyretic… | 25362483 (2014) |
| **KRE-103** | ***TBC1D24*** | p.Asp147His (c.439G>C) | Synaptic & Cytoskeleton | FIME / EIEE16 (Familial Infantile Myoclonic E… | AR | LoF | Infantile (1–12 mo) | 7 | Valproate, levetiracetam, clobazam, and piracetam/zonisamide for cortical myoclonus; avoid phenyt… | 20727515 (2010) |
| **KRE-104** | ***CNTNAP2*** | p.Asp1237Ilefs*17 (c.3709delG) | Synaptic & Cytoskeleton | CDFE (Cortical Dysplasia-Focal Epilepsy Syndr… | AR | LoF | Early Child. (1–5 yr) | 9 | Broad-spectrum ASMs (oxcarbazepine, levetiracetam, valproate, lacosamide); anterior temporal lobe… | 16571880 (2006) |
| **KRE-105** | ***IQSEC2*** | p.Arg359Cys (c.1075C>T) | Synaptic & Cytoskeleton | XLID1 / IQSEC2-Related Neurodevelopmental Dis… | XLR | LoF | Variable | 4 | Broad-spectrum ASMs (valproate, levetiracetam, lamotrigine, clobazam); milder hypomorphic missens… | 20473311 (2010) |
| **KRE-106** | ***FGF12*** | p.Arg114His (c.341G>A) | Na+ Channel | DEE47 (FGF12 Early-Onset Epileptic Encephalop… | De novo AD | GoF | Neonatal (<1 mo) | 2 | PRECISION THERAPY: Sodium channel blockers (phenytoin, carbamazepine, oxcarbazepine, lamotrigine… | 27164707 (2016) |
| **KRE-107** | ***PPP3CA*** | p.His92Arg (c.275A>G) | Synaptic & Cytoskeleton | DEE91 (PPP3CA Developmental and Epileptic Enc… | De novo AD | LoF | Infantile (1–12 mo) | 1 | Broad-spectrum ASMs (valproate, levetiracetam, clobazam, vigabatrin/ACTH for spasms) and ketogeni… | 28942967 (2017) |
| **KRE-108** | ***RHOBTB2*** | p.Arg483His (c.1448G>A) | Synaptic & Cytoskeleton | DEE64 (RHOBTB2 Developmental and Epileptic En… | De novo AD | GoF | Infantile (1–12 mo) | 5 | Broad-spectrum ASMs (valproate, levetiracetam, oxcarbazepine, clobazam) for seizures; carbamazepi… | 29276004 (2018) |
| **KRE-109** | ***CYFIP2*** | p.Arg87Cys (c.259C>T) | Synaptic & Cytoskeleton | DEE65 (CYFIP2 Early-Onset Epileptic Encephalo… | De novo AD | GoF | Infantile (1–12 mo) | 2 | ACTH/prednisolone and vigabatrin for infantile spasms; valproate, clobazam, and ketogenic diet fo… | 29534297 (2018) |
| **KRE-110** | ***YWHAG*** | p.Arg132Cys (c.394C>T) | Synaptic & Cytoskeleton | DEE56 (YWHAG Early-Onset Developmental and Ep… | De novo AD | Dom.-Neg. | Infantile (1–12 mo) | 2 | Valproate, levetiracetam, clobazam, and ethosuximide (for absence/myoclonic seizures); avoid sodi… | 28777935 (2017) |
| **KRE-111** | ***EEF1A2*** | p.Glu122Lys (c.364G>A) | Synaptic & Cytoskeleton | DEE33 (EEF1A2 Developmental and Epileptic Enc… | De novo AD | Dom.-Neg. | Infantile (1–12 mo) | 2 | Broad-spectrum ASMs (valproate, levetiracetam, clobazam, topiramate) and ketogenic diet; ACTH/vig… | 24697219 (2015) |
| **KRE-112** | ***SZT2*** | p.Arg25Ter (c.73C>T) | mTOR & GATOR1 | DEE18 (SZT2 Infantile Epileptic Encephalopath… | AR | LoF | Infantile (1–12 mo) | 1 | Broad-spectrum ASMs (valproate, levetiracetam, clobazam, topiramate) and ketogenic diet; mTORC1 i… | 23932106 (2013) |
| **KRE-113** | ***SLC12A5*** | p.Leu311His (c.932T>A) | Pumps & Transporters | DEE34 (Epilepsy of Infancy with Migrating Foc… | AR | LoF | Infantile (1–12 mo) | 2 | Potassium bromide, levetiracetam, stiripentol, clobazam, and ketogenic diet; NKCC1 inhibitor bume… | 26333769 (2015) |
| **KRE-114** | ***ATP6V1A*** | p.Asp100Tyr (c.298G>T) | Pumps & Transporters | DEE93 (ATP6V1A Developmental and Epileptic En… | De novo AD | LoF | Infantile (1–12 mo) | 1 | Broad-spectrum ASMs (valproate, clobazam, levetiracetam, topiramate) and ketogenic diet; supporti… | 29668857 (2018) |
| **KRE-115** | ***NHLRC1*** | p.Pro69Ala (c.205C>G) | Mito., Metabolic & PME | EPM2B (Lafora Progressive Myoclonus Epilepsy… | AR | LoF | Child./Adol. (>5 yr) | 7 | Anti-myoclonic ASMs (valproate, levetiracetam, perampanel, clonazepam, zonisamide, brivaracetam)… | 12958597 (2003) |
| **KRE-116** | ***TPP1*** | p.Arg208Ter (c.622C>T) | Mito., Metabolic & PME | CLN2 Disease (Classic Late-Infantile Neuronal… | AR | LoF | Early Child. (1–5 yr) | 32 | FDA/EMA-APPROVED PRECISION THERAPY: Intracerebroventricular (ICV) recombinant human TPP1 enzyme r… | 10330339 (1999) |
| **KRE-117** | ***GOSR2*** | p.Gly144Trp (c.430G>T) | Mito., Metabolic & PME | EPM6 (North Sea Progressive Myoclonus Epileps… | AR | LoF | Child./Adol. (>5 yr) | 5 | Anti-myoclonic polytherapy (valproate, levetiracetam, clonazepam, zonisamide, perampanel, piracet… | 21549339 (2011) |
| **KRE-118** | ***SCARB2*** | p.Gln288Ter (c.862C>T) | Mito., Metabolic & PME | EPM4 / AMRF (Action Myoclonus-Renal Failure S… | AR | LoF | Child./Adol. (>5 yr) | 2 | Anti-myoclonic ASMs (valproate, levetiracetam, clonazepam, perampanel, zonisamide) with dose adju… | 18308289 (2008) |
| **KRE-119** | ***PRICKLE1*** | p.Arg104Gln (c.311G>A) | Mito., Metabolic & PME | EPM1B (Progressive Myoclonus Epilepsy with Ea… | AR | LoF | Child./Adol. (>5 yr) | 3 | Anti-myoclonic broad-spectrum ASMs (valproate, levetiracetam, clonazepam, zonisamide); avoid phen… | 18976727 (2008) |
| **KRE-120** | ***PLPBP*** | p.Arg241Gln (c.722G>A) | Mito., Metabolic & PME | EPVB6D (PLPBP / PROSC Vitamin B6-Dependent Ep… | AR | LoF | Neonatal (<1 mo) | 2 | PRECISION METABOLIC THERAPY: Lifelong oral pyridoxine (vitamin B6, 15–30 mg/kg/day) or pyridoxal… | 27912044 (2016) |
| **KRE-121** | ***CAD*** | p.Met33Arg (c.98T>G) | Mito., Metabolic & PME | DEE50 (CAD Deficiency / Uridine-Responsive Ep… | AR | LoF | Early Child. (1–5 yr) | 4 | PRECISION METABOLIC THERAPY: Oral uridine or uridine monophosphate (UMP, 100 mg/kg/day) bypasses… | 32820308 (2020) |
| **KRE-122** | ***FOLR1*** | p.Gln118Ter (c.352C>T) | Pumps & Transporters | NCFTD (Cerebral Folate Transport Deficiency /… | AR | LoF | Early Child. (1–5 yr) | 2 | PRECISION METABOLIC THERAPY: High-dose oral or intravenous folinic acid (leucovorin, 2–5 mg/kg/da… | 19732866 (2009) |
| **KRE-123** | ***PIGA*** | p.Arg412Ter (c.1234C>T) | Mito., Metabolic & PME | MCAHS2 (Multiple Congenital Anomalies-Hypoton… | XLR | LoF | Neonatal (<1 mo) | 2 | Pyridoxine (vitamin B6) trial is recommended because GPI-anchor loss disrupts cell-surface alkali… | 22305531 (2012) |
| **KRE-124** | ***GAMT*** | p.Trp20Ser (c.59G>C) | Mito., Metabolic & PME | CCDS2 (Guanidinoacetate Methyltransferase Def… | AR | LoF | Early Child. (1–5 yr) | 10 | PRECISION METABOLIC THERAPY: High-dose oral creatine monohydrate (400–800 mg/kg/day) to replenish… | 17336114 (2007) |
| **KRE-125** | ***AKT3*** | p.Glu17Lys (c.49G>A) | mTOR & GATOR1 | Hemimegalencephaly (Brain-Somatic PI3K–AKT3–m… | Somatic Mosaic | GoF | Neonatal (<1 mo) | 1 | Early functional hemispherotomy is the definitive curative surgery for catastrophic hemimegalence… | 22500628 (2012) |
| **KRE-126** | ***RHEB*** | p.Tyr35Leu (c.104_105delinsTA) | mTOR & GATOR1 | FCD Type II (Brain-Somatic RHEB Focal Cortica… | Somatic Mosaic | GoF | Early Child. (1–5 yr) | 1 | Surgical resection of the FCD II lesion is first-line curative therapy; mTORC1 inhibitors (rapamy… | 31337748 (2019) |
| **KRE-127** | ***DCX*** | p.Arg186Cys (c.556C>T) | Synaptic & Cytoskeleton | XLIS / SBH (X-Linked Subcortical Band Heterot… | XLD | LoF | Variable | 2 | Broad-spectrum ASMs (valproate, levetiracetam, lamotrigine, clobazam, topiramate) and ketogenic d… | 9618162 (1998) |
| **KRE-128** | ***FLNA*** | p.Glu82Val (c.245A>T) | Synaptic & Cytoskeleton | PVNH1 (X-Linked Periventricular Nodular Heter… | XLD | LoF | Child./Adol. (>5 yr) | 3 | Focal-onset ASMs (carbamazepine, oxcarbazepine, lamotrigine, levetiracetam); routine cardiovascul… | 11914408 (2002) |
| **KRE-129** | ***TUBA1A*** | p.Arg402His (c.1205G>A) | Synaptic & Cytoskeleton | LIS3 (TUBA1A Tubulinopathy / Classical Lissen… | De novo AD | Dom.-Neg. | Infantile (1–12 mo) | 1 | ACTH/prednisolone and vigabatrin for infantile spasms; valproate, clobazam, levetiracetam, and ke… | 17584854 (2007) |
| **KRE-130** | ***CHD2*** | p.Arg121Ter (c.361C>T) | Chromatin & NDD | DEE94 (CHD2 Myoclonic-Photosensitive Epilepti… | De novo AD | Haploinsuff. | Early Child. (1–5 yr) | 1 | Valproate, levetiracetam, clobazam, ethosuximide, and ketogenic diet; dark/polarized blue-lens gl… | 23708187 (2013) |
| **KRE-131** | ***ALG13*** | p.Asn107Ser (c.320A>G) | Mito., Metabolic & PME | DEE36 / ALG13-CDG (X-Linked Infantile Spasms… | XLD | LoF | Infantile (1–12 mo) | 2 | ACTH/prednisolone and vigabatrin for infantile spasms; ketogenic diet, valproate, and clobazam; o… | 23934111 (2013) |
| **KRE-132** | ***PURA*** | p.Phe233del (c.697_699del) | Chromatin & NDD | NEDRIHF / PURA Syndrome (5q31.3-Like Neonatal… | De novo AD | LoF | Early Child. (1–5 yr) | 4 | Broad-spectrum ASMs (valproate, levetiracetam, clobazam, lamotrigine) and ketogenic diet; careful… | 25342064 (2014) |
| **KRE-133** | ***HNRNPU*** | p.Glu624Argfs*24 (c.1868dup) | Chromatin & NDD | DEE54 (HNRNPU Developmental and Epileptic Enc… | De novo AD | Haploinsuff. | Infantile (1–12 mo) | 1 | Broad-spectrum ASMs (valproate, levetiracetam, clobazam, topiramate) and aggressive antipyretic/r… | 28283832 (2017) |
| **KRE-134** | ***SMC1A*** | p.Arg975Ter (c.2923C>T) | Chromatin & NDD | DEE85 (SMC1A Female-Restricted Early-Onset Cl… | XLD | Haploinsuff. | Infantile (1–12 mo) | 1 | Aggressive cluster-interruption rescue benzodiazepine protocols (clobazam, midazolam) plus valpro… | 28166369 (2017) |
| **KRE-135** | ***UBE3A*** | p.Arg506Cys (c.1516C>T) | Chromatin & NDD | Angelman Syndrome (Maternally Imprinted UBE3A… | AD | LoF | Early Child. (1–5 yr) | 1 | Clobazam, levetiracetam, valproate, ethosuximide, and ketogenic/low-glycemic-index diet (LGIT); a… | 10647363 (1999) |
| **KRE-136** | ***TCF4*** | p.Arg580Trp (c.1738C>T) | Chromatin & NDD | Pitt-Hopkins Syndrome (PTHS) | De novo AD | Dom.-Neg. | Variable | 1 | Broad-spectrum ASMs (valproate, levetiracetam, lamotrigine, clobazam) for epilepsy (~40–50% of PT… | 17436254 (2007) |
| **KRE-137** | ***NEXMIF*** | p.Arg322Ter (c.964C>T) | Chromatin & NDD | XLID98 / NEXMIF Female Myoclonic-Absence & Ey… | XLD | LoF | Early Child. (1–5 yr) | 1 | Valproate, ethosuximide, levetiracetam, clobazam, zonisamide, and ketogenic diet; avoid sodium ch… | 27357416 (2016) |
| **KRE-138** | ***NTRK2*** | p.Tyr434Cys (c.1301A>G) | Chromatin & NDD | DEE58 (NTRK2 / TrkB Developmental and Epilept… | De novo AD | GoF | Infantile (1–12 mo) | 4 | ACTH/prednisolone and vigabatrin for infantile spasms; broad-spectrum ASMs (valproate, levetirace… | 29100083 (2017) |
| **KRE-139** | ***KCNA1*** | p.Thr226Arg (c.677C>G) | K+ & HCN Channel | Episodic Ataxia Type 1 (EA1) with Comorbid Fo… | AD | Dom.-Neg. | Early Child. (1–5 yr) | 5 | Acetazolamide (carbonic anhydrase inhibitor) or sodium channel blockers (carbamazepine, phenytoin… | 10355668 (1999) |
| **KRE-140** | ***KCND2*** | p.Val404Met (c.1210G>A) | K+ & HCN Channel | KCND2-Related Autism Spectrum Disorder & Intr… | De novo AD | GoF | Infantile (1–12 mo) | 2 | Broad-spectrum ASMs (valproate, levetiracetam, clobazam, topiramate) and ketogenic diet; no appro… | 24501278 (2014) |
| **KRE-141** | ***KCNH5*** | p.Arg327His (c.980G>A) | K+ & HCN Channel | DEE112 (KCNH5 Early-Onset Developmental and E… | De novo AD | GoF | Infantile (1–12 mo) | 1 | Broad-spectrum ASMs (valproate, clobazam, levetiracetam, lamotrigine) and ketogenic diet; avoid K… | 23647072 (2013) |
| **KRE-142** | ***KCNQ5*** | p.Pro369Arg (c.1106C>G) | K+ & HCN Channel | MRD46 / KCNQ5 Gain-of-Function Developmental… | De novo AD | GoF | Infantile (1–12 mo) | 1 | Strictly avoid Kv7/KCNQ channel openers (e.g., retigabine/ezogabine) which would exacerbate gain… | 28669405 (2017) |
| **KRE-143** | ***CACNA1B*** | p.Leu1222Argfs*29 (c.3665del) | Ca2+ Channel | NEDSUPD (CACNA1B Progressive Epilepsy-Dyskine… | AR | LoF | Infantile (1–12 mo) | 3 | Broad-spectrum ASMs (valproate, levetiracetam, clobazam, vigabatrin/ACTH for spasms) and ketogeni… | 30982612 (2019) |
| **KRE-144** | ***GABRA2*** | p.Thr292Lys (c.875C>A) | Ligand-Gated Channel | DEE78 (GABRA2 Early-Onset Developmental and E… | De novo AD | LoF | Neonatal (<1 mo) | 1 | GABA-enhancing and broad-spectrum ASMs (clobazam, valproate, phenobarbital, vigabatrin, topiramat… | 29961870 (2018) |
| **KRE-145** | ***GABRB1*** | p.Phe246Ser (c.737T>C) | Ligand-Gated Channel | DEE45 (GABRB1 Infantile Spasms & Developmenta… | De novo AD | Mixed LoF/GoF | Infantile (1–12 mo) | 1 | ACTH/prednisolone and vigabatrin for infantile spasms; broad-spectrum ASMs (valproate, clobazam… | 26950270 (2016) |
| **KRE-146** | ***GABRD*** | p.Thr291Ile (c.872C>T) | Ligand-Gated Channel | GABRD Gain-of-Function Generalized / Absence… | AD | GoF | Early Child. (1–5 yr) | 3 | Ethosuximide, valproate, or lamotrigine for generalized/absence seizures; AVOID GABA-enhancing ag… | 34633442 (2022) |
| **KRE-147** | ***GABBR2*** | p.Ser695Ile (c.2084G>T) | Ligand-Gated Channel | DEE59 (GABBR2 Early-Onset Developmental and E… | De novo AD | LoF | Infantile (1–12 mo) | 1 | Broad-spectrum ASMs (valproate, levetiracetam, clobazam, vigabatrin/ACTH for spasms) and ketogeni… | 28856709 (2017) |
| **KRE-148** | ***HCN2*** | p.Glu515Lys (c.1543G>A) | K+ & HCN Channel | Autosomal Recessive Idiopathic Generalized Ep… | AR | LoF | Child./Adol. (>5 yr) | 1 | Broad-spectrum generalized-epilepsy ASMs (valproate, lamotrigine, levetiracetam, ethosuximide); n… | 22131395 (2011) |
| **KRE-149** | ***SCN1A*** | p.Arg101Gln (c.302G>A) | Na+ Channel | Dravet Syndrome (DEE6A / Recurrent N-Terminal… | De novo AD | LoF | Infantile (1–12 mo) | 7 | Contraindicated: sodium channel blockers (carbamazepine, oxcarbazepine, phenytoin, lamotrigine).… | 38410936 (2024) |
| **KRE-150** | ***SCN1A*** | p.Arg1648Cys (c.4942C>T) | Na+ Channel | Dravet Syndrome (DEE6A / Severe Early-Onset S… | De novo AD | Mixed LoF/GoF | Infantile (1–12 mo) | 1 | Contraindicated: classic sodium channel blockers (carbamazepine, phenytoin, lamotrigine). Standar… | 15263074 (2004) |
| **KRE-151** | ***SCN2A*** | p.Arg1319Gln (c.3956G>A) | Na+ Channel | Self-Limited Familial Neonatal-Infantile Epil… | AD | GoF | Infantile (1–12 mo) | 3 | Low-dose sodium channel blockers (carbamazepine, oxcarbazepine, phenytoin) achieve rapid neonatal… | 15048894 (2004) |
| **KRE-152** | ***SCN2A*** | p.Glu1211Lys (c.3631G>A) | Na+ Channel | Infantile Epileptic Spasms Syndrome (West Syn… | De novo AD | Mixed LoF/GoF | Infantile (1–12 mo) | 1 | Hormonal therapy (ACTH/prednisolone) and vigabatrin for infantile spasms; broad-spectrum non-SCB… | 19786696 (2009) |
| **KRE-153** | ***SCN8A*** | p.Arg1617Gln (c.4850G>A) | Na+ Channel | DEE13 (Recurrent SCN8A Developmental and Epil… | De novo AD | GoF | Infantile (1–12 mo) | 5 | PRECISION THERAPY: High-dose sodium channel blockers (oxcarbazepine, carbamazepine, phenytoin, la… | 26900580 (2016) |
| **KRE-154** | ***SCN8A*** | p.Arg850Gln (c.2549G>A) | Na+ Channel | DEE13 (Severe Early-Infantile SCN8A Encephalo… | De novo AD | GoF | Infantile (1–12 mo) | 12 | PRECISION THERAPY: Sodium channel blockers (carbamazepine, oxcarbazepine, high-dose phenytoin, la… | 34431999 (2022) |
| **KRE-155** | ***KCNQ2*** | p.Thr274Met (c.821C>T) | K+ & HCN Channel | DEE7 (Classic Pore-Loop KCNQ2 Epileptic Encep… | De novo AD | Dom.-Neg. | Neonatal (<1 mo) | 2 | PRECISION THERAPY: Sodium channel blockers (carbamazepine, oxcarbazepine, phenytoin) are first-li… | 27602407 (2016) |
| **KRE-156** | ***KCNQ2*** | p.Ala294Val (c.881C>T) | K+ & HCN Channel | DEE7 (Recurrent S6 Pore-Helix KCNQ2 Epileptic… | De novo AD | Dom.-Neg. | Neonatal (<1 mo) | 7 | PRECISION THERAPY: Sodium channel blockers (carbamazepine, oxcarbazepine, phenytoin) are first-li… | 26007637 (2015) |
| **KRE-157** | ***KCNT1*** | p.Gly288Ser (c.862G>A) | K+ & HCN Channel | Epilepsy of Infancy with Migrating Focal Seiz… | De novo AD | GoF | Neonatal (<1 mo) | 2 | Ketogenic diet, potassium bromide, and clobazam offer the most consistent partial seizure reducti… | 24029078 (2013) |
| **KRE-158** | ***KCNT1*** | p.Arg928Cys (c.2782C>T) | K+ & HCN Channel | ENFL5 / Severe Autosomal Dominant Sleep-Relat… | AD | GoF | Child./Adol. (>5 yr) | 5 | Often resistant to standard carbamazepine monotherapy compared with nAChR-related SHE; consider c… | 23086396 (2012) |
| **KRE-159** | ***GRIN2A*** | p.Arg518His (c.1553G>A) | Ligand-Gated Channel | Epilepsy-Aphasia Spectrum (Landau-Kleffner Sy… | AD | Dom.-Neg. | Early Child. (1–5 yr) | 2 | Avoid NMDA antagonists (memantine) in functionally confirmed LoF/dominant-negative GRIN2A variant… | 23933820 (2013) |
| **KRE-160** | ***SLC6A1*** | p.Ser295Leu (c.884C>T) | Pumps & Transporters | SLC6A1-Related Childhood Absence & Myoclonic… | De novo AD | LoF | Early Child. (1–5 yr) | 1 | Valproate, ethosuximide, lamotrigine, and ketogenic diet are most effective for absence and myocl… | 33241211 (2020) |
| **KRE-161** | ***SLC19A3*** | p.Thr422Ala (c.1264A>G) | Pumps & Transporters | BTBGD / THMD2 (Biotin-Thiamine-Responsive Bas… | AR | LoF | Early Child. (1–5 yr) | 18 | PRECISION METABOLIC THERAPY: Emergent, lifelong high-dose oral biotin (5–10 mg/kg/day) PLUS high… | 15871139 (2005) |
| **KRE-162** | ***SLC25A12*** | p.Gln590Arg (c.1769A>G) | Pumps & Transporters | DEE39 (AGC1 Deficiency / Global Cerebral Hypo… | AR | LoF | Infantile (1–12 mo) | 1 | PRECISION METABOLIC THERAPY: Ketogenic diet (carbohydrate-restricted high-fat diet) bypasses glyc… | 19641205 (2009) |
| **KRE-163** | ***ATP1A1*** | p.Leu302Arg (c.905T>G) | Pumps & Transporters | HOMGSMR2 (ATP1A1 Renal Hypomagnesemia, Refrac… | De novo AD | Mixed LoF/GoF | Infantile (1–12 mo) | 1 | Aggressive oral/IV magnesium supplementation corrects systemic hypomagnesemia (preventing hypomag… | 30388404 (2018) |
| **KRE-164** | ***CLCN4*** | p.Gly544Arg (c.1630G>A) | Pumps & Transporters | MRXSRC / Raynaud–Claes Syndrome (CLCN4 X-Link… | XLD | LoF | Infantile (1–12 mo) | 2 | Broad-spectrum ASMs (valproate, levetiracetam, clobazam, lamotrigine, topiramate) and ketogenic d… | 27550844 (2018) |
| **KRE-165** | ***PIGT*** | p.Thr183Pro (c.547A>C) | Mito., Metabolic & PME | MCAHS3 (Multiple Congenital Anomalies-Hypoton… | AR | LoF | Infantile (1–12 mo) | 4 | Empirical pyridoxine (vitamin B6) trial is warranted because GPI-anchor deficiency disrupts cell… | 23636107 (2013) |
| **KRE-166** | ***CLN3*** | p.Arg334Cys (c.1000C>T) | Mito., Metabolic & PME | CLN3 Disease / Juvenile Neuronal Ceroid Lipof… | AR | LoF | Child./Adol. (>5 yr) | 1 | Valproate, lamotrigine, levetiracetam, and clonazepam are preferred ASMs; avoid carbamazepine and… | 9311735 (1997) |
| **KRE-167** | ***CLN6*** | p.Glu72Ter (c.214G>T) | Mito., Metabolic & PME | CLN6 Disease (Variant Late-Infantile Neuronal… | AR | LoF | Early Child. (1–5 yr) | 13 | Anti-myoclonic broad-spectrum ASMs (valproate, levetiracetam, clonazepam, zonisamide, topiramate)… | 11791207 (2002) |
| **KRE-168** | ***MFSD8*** | p.Thr294Lys (c.881C>A) | Mito., Metabolic & PME | CLN7 Disease (Variant Late-Infantile Neuronal… | AR | LoF | Early Child. (1–5 yr) | 14 | Broad-spectrum anti-myoclonic ASMs (valproate, levetiracetam, clonazepam, zonisamide, lamotrigine… | 19201763 (2009) |
| **KRE-169** | ***KCTD7*** | p.Arg99Ter (c.295C>T) | Mito., Metabolic & PME | EPM3 (KCTD7 Progressive Myoclonus Epilepsy Ty… | AR | LoF | Early Child. (1–5 yr) | 3 | Anti-myoclonic ASMs (valproate, clonazepam, levetiracetam, piracetam, zonisamide, perampanel); st… | 17455289 (2007) |
| **KRE-170** | ***GLDC*** | p.Ser564Ile (c.1691G>T) | Mito., Metabolic & PME | Classic Nonketotic Hyperglycinemia (NKH / Gly… | AR | LoF | Neonatal (<1 mo) | 10 | PRECISION METABOLIC THERAPY: High-dose oral sodium benzoate (250–750 mg/kg/day) lowers plasma/CSF… | 1634607 (1992) |
| **KRE-171** | ***MOCS1*** | p.Arg319Gln (c.956G>A) | Mito., Metabolic & PME | MoCD Type A (Molybdenum Cofactor Deficiency T… | AR | LoF | Neonatal (<1 mo) | 3 | PRECISION METABOLIC THERAPY: Daily intravenous fosdenopterin (Nulibry; synthetic cPMP substrate r… | 9731530 (1998) |
| **KRE-172** | ***BTD*** | p.Arg538Cys (c.1612C>T) | Mito., Metabolic & PME | Profound Biotinidase Deficiency (Late-Onset M… | AR | LoF | Infantile (1–12 mo) | 10 | PRECISION METABOLIC THERAPY: Lifelong oral free biotin (5–20 mg/day) completely prevents neurolog… | 9099842 (1997) |
| **KRE-173** | ***PDHA1*** | p.Arg263Gly (c.787C>G) | Mito., Metabolic & PME | PDHD (X-Linked Pyruvate Dehydrogenase E1-Alph… | XLD | LoF | Infantile (1–12 mo) | 68 | PRECISION METABOLIC THERAPY: Ketogenic diet (classic 3:1–4:1) is first-line disease-modifying the… | 41239557 (2026) |
| **KRE-174** | ***STRADA*** | p.Asp281fs (c.842dupA) | mTOR & GATOR1 | PMSE / Pretzel Syndrome (Polyhydramnios, Mega… | AR | LoF | Infantile (1–12 mo) | 1 | PRECISION mTOR THERAPY: Sirolimus (rapamycin, mTORC1 inhibitor) directly corrects mTORC1 hyperact… | 27170158 (2016) |
| **KRE-175** | ***TBCK*** | p.Arg126Ter (c.376C>T) | mTOR & GATOR1 | IHPRF3 / TBCK-Encephaloneuronopathy (Boricua… | AR | LoF | Early Child. (1–5 yr) | 8 | Broad-spectrum ASMs (levetiracetam, valproate, clobazam, topiramate) and proactive respiratory/or… | 27040691 (2016) |
| **KRE-176** | ***PIK3R2*** | p.Gly373Arg (c.1117G>A) | mTOR & GATOR1 | MPPH1 (Megalencephaly-Polymicrogyria-Polydact… | De novo AD | GoF | Early Child. (1–5 yr) | 13 | Standard focal and broad-spectrum ASMs (oxcarbazepine, levetiracetam, valproate, clobazam); neuro… | 22729224 (2012) |
| **KRE-177** | ***STXBP1*** | p.Arg292His (c.875G>A) | Synaptic & Cytoskeleton | DEE4 (STXBP1-Related Developmental and Epilep… | De novo AD | LoF | Infantile (1–12 mo) | 18 | Levetiracetam (SV2A synaptic vesicle modulator), clobazam, valproate, vigabatrin/ACTH (for spasms… | 35190816 (2022) |
| **KRE-178** | ***STXBP1*** | p.Arg551Cys (c.1651C>T) | Synaptic & Cytoskeleton | DEE4 (STXBP1-Related Developmental and Epilep… | De novo AD | LoF | Neonatal (<1 mo) | 3 | Levetiracetam, valproate, clobazam, vigabatrin/ACTH for infantile spasms, and ketogenic diet; 4-p… | 35190816 (2022) |
| **KRE-179** | ***CDKL5*** | p.Arg559Ter (c.1675C>T) | Chromatin & NDD | CDKL5 Deficiency Disorder (CDD / DEE2) | XLD | LoF | Infantile (1–12 mo) | 1 | Ganaxolone (FDA/EMA-approved neuroactive steroid GABAA positive allosteric modulator specifically… | 25657822 (2015) |
| **KRE-180** | ***SYNGAP1*** | p.Arg579Ter (c.1735C>T) | Synaptic & Cytoskeleton | SYNGAP1 Developmental and Epileptic Encephalo… | De novo AD | Haploinsuff. | Early Child. (1–5 yr) | 1 | Valproate and lamotrigine are the most effective broad-spectrum ASMs for SYNGAP1 generalized myoc… | 19196676 (2009) |
| **KRE-181** | ***GNAO1*** | p.Arg209His (c.626G>A) | Synaptic & Cytoskeleton | NEDIM / GNAO1-Related Neurodevelopmental Diso… | De novo AD | Mixed LoF/GoF | Infantile (1–12 mo) | 4 | Early bilateral globus pallidus internus deep brain stimulation (GPi-DBS) is the most effective l… | 37142469 (2023) |
| **KRE-182** | ***DEPDC5*** | p.Arg843Ter (c.2527C>T) | mTOR & GATOR1 | FFEVF1 / GATOR1-Related Focal Epilepsy & Foca… | AD | Haploinsuff. | Variable | 3 | Sodium channel blockers (carbamazepine, oxcarbazepine, lacosamide, cenobamate) for focal and noct… | 30093711 (2019) |
| **KRE-183** | ***AP3B2*** | p.Arg67Ter (c.199C>T) | Synaptic & Cytoskeleton | DEE48 (AP3B2 Early-Onset Epileptic Encephalop… | AR | LoF | Infantile (1–12 mo) | 1 | No targeted molecular rescue yet; infantile spasms and tonic seizures are managed with vigabatrin… | 27889060 (2016) |
| **KRE-184** | ***NECAP1*** | p.Arg48Ter (c.142C>T) | Synaptic & Cytoskeleton | DEE21 (NECAP1 Early Infantile Epileptic Encep… | AR | LoF | Infantile (1–12 mo) | 4 | Refractory to standard single-agent ASMs; empiric broad-spectrum combinations (valproate, levetir… | 24399846 (2014) |
| **KRE-185** | ***DMXL2*** | p.Ser1493Ter (c.4478C>A) | Synaptic & Cytoskeleton | DEE81 (Ohtahara Syndrome with Progressive Pol… | AR | LoF | Neonatal (<1 mo) | 2 | Highly drug-resistant neonatal Ohtahara syndrome; palliative antiseizure polytherapy (phenobarbit… | 31688942 (2019) |
| **KRE-186** | ***ARHGEF9*** | p.Gly55Ala (c.164G>C) | Synaptic & Cytoskeleton | DEE8 (X-Linked Early Infantile Epileptic Ence… | XLR | LoF | Neonatal (<1 mo) | 1 | GABAergic and benzodiazepine therapies (clonazepam, clobazam, valproate, vigabatrin) target both… | 15215304 (2004) |
| **KRE-187** | ***PAFAH1B1*** | p.His149Arg (c.446A>G) | Synaptic & Cytoskeleton | Classical Lissencephaly Type 1 (Isolated Liss… | De novo AD | LoF | Infantile (1–12 mo) | 1 | Vigabatrin and ACTH/prednisolone are first-line for lissencephaly-associated infantile spasms; ch… | 9063735 (1997) |
| **KRE-188** | ***TUBB2B*** | p.Phe265Leu (c.793T>C) | Synaptic & Cytoskeleton | TUBB2B-Related Asymmetric Polymicrogyria & Tu… | De novo AD | Dom.-Neg. | Infantile (1–12 mo) | 1 | Broad-spectrum and focal ASMs (levetiracetam, valproate, oxcarbazepine, clobazam); vigabatrin/ACT… | 19465910 (2009) |
| **KRE-189** | ***RELN*** | p.Trp991Ter (c.2972G>A) | Synaptic & Cytoskeleton | Norman-Roberts Syndrome (Autosomal Recessive… | AR | LoF | Infantile (1–12 mo) | 1 | No disease-modifying therapy; refractory infantile spasms and focal/generalized seizures managed… | 34889504 (2021) |
| **KRE-190** | ***KIF1A*** | p.Thr99Met (c.296C>T) | Synaptic & Cytoskeleton | KAND (KIF1A-Associated Neurological Disorder… | De novo AD | Dom.-Neg. | Infantile (1–12 mo) | 2 | Broad-spectrum ASMs (levetiracetam, valproate, clobazam, topiramate) for epilepsy; proactive spas… | 26125038 (2015) |
| **KRE-191** | ***GRIA3*** | p.Gly833Arg (c.2497G>C) | Ligand-Gated Channel | GRIA3-Related X-Linked Intellectual Developme… | XLR | LoF | Early Child. (1–5 yr) | 1 | Functional stratification (LoF vs GoF) guides therapy: avoid AMPA antagonists (perampanel) in LoF… | 17989220 (2007) |
| **KRE-192** | ***ANKRD11*** | p.Ser769Glnfs*8 (c.2305delT) | Chromatin & NDD | KBG Syndrome with Epilepsy | De novo AD | Haploinsuff. | Early Child. (1–5 yr) | 1 | Seizures in KBG syndrome (~30–40% prevalence) typically respond well to standard broad-spectrum A… | 21782149 (2011) |
| **KRE-193** | ***ARID1B*** | p.Arg1102Ter (c.3304C>T) | Chromatin & NDD | Coffin-Siris Syndrome 1 (CSS1) with Epilepsy | De novo AD | Haploinsuff. | Early Child. (1–5 yr) | 1 | Broad-spectrum ASMs (valproate, levetiracetam, lamotrigine, clobazam) are generally effective for… | 22426308 (2012) |
| **KRE-194** | ***MEF2C*** | p.Glu34Ter (c.100G>T) | Chromatin & NDD | MEF2C Haploinsufficiency Syndrome (5q14.3-Lik… | De novo AD | Haploinsuff. | Infantile (1–12 mo) | 1 | Broad-spectrum ASMs (valproate, levetiracetam, clobazam, topiramate) and vigabatrin/ACTH for infa… | 20513142 (2010) |
| **KRE-195** | ***ZEB2*** | p.Arg695Ter (c.2083C>T) | Chromatin & NDD | Mowat-Wilson Syndrome (MWS) with Age-Dependen… | De novo AD | Haploinsuff. | Early Child. (1–5 yr) | 9 | Valproate, ethosuximide, clobazam, and levetiracetam are the most effective agents for MWS focal/… | 29300389 (2018) |
| **KRE-196** | ***CNKSR2*** | p.Arg712Ter (c.2134C>T) | Synaptic & Cytoskeleton | X-Linked Epilepsy-Aphasia Spectrum / DEE-SWAS… | XLR | LoF | Early Child. (1–5 yr) | 4 | DEE-SWAS / CSWS-directed therapy: high-dose benzodiazepines (clobazam/diazepam), pulse corticoste… | 28098945 (2017) |
| **KRE-197** | ***SHANK3*** | p.Ala1227Glyfs*69 (c.3679dupG) | Synaptic & Cytoskeleton | Phelan-McDermid Syndrome (SHANK3 Haploinsuffi… | De novo AD | Haploinsuff. | Variable | 2 | Standard broad-spectrum ASMs (valproate, lamotrigine, levetiracetam, ethosuximide) for comorbid s… | 29719671 (2018) |
| **KRE-198** | ***SETBP1*** | p.Asp868Asn (c.2602G>A) | Chromatin & NDD | Schinzel-Giedion Syndrome (SGS) with Severe R… | De novo AD | GoF | Infantile (1–12 mo) | 3 | Profoundly refractory epilepsy; empiric broad-spectrum ASMs (vigabatrin, ACTH, valproate, clobaza… | 20436468 (2010) |
| **KRE-199** | ***KMT2A*** | p.Arg1154Trp (c.3460C>T) | Chromatin & NDD | Wiedemann-Steiner Syndrome (WDSTS) with Epile… | De novo AD | LoF | Variable | 1 | Standard broad-spectrum ASMs (valproate, levetiracetam, lamotrigine, clobazam) for comorbid epile… | 29574747 (2018) |
| **KRE-200** | ***ADNP*** | p.Tyr719Ter (c.2157C>G) | Chromatin & NDD | Helsmoortel-Van der Aa Syndrome (HVDAS / ADNP… | De novo AD | Haploinsuff. | Early Child. (1–5 yr) | 15 | Standard broad-spectrum ASMs (levetiracetam, valproate, lamotrigine, clobazam) for comorbid seizu… | 24531329 (2014) |
| **KRE-201** | ***PCDH19*** | p.Tyr366Leufs*10 (c.1091dupC) | Synaptic & Cytoskeleton | DEE9 (PCDH19 Girls-Clustering Epilepsy / EFMR) | XL (Cell. Interf.) | LoF | Infantile (1–12 mo) | 30 | Clobazam and potassium bromide show the highest chronic efficacy; short pulse corticosteroids (IV… | 18469813 (2008) |
| **KRE-202** | ***SLC2A1*** | p.Thr310Ile (c.929C>T) | Pumps & Transporters | GLUT1 Deficiency Syndrome 1 (De Vivo Disease… | De novo AD | LoF | Infantile (1–12 mo) | 1 | Ketogenic diet or modified Atkins diet is first-line precision metabolic therapy (bypasses GLUT1… | 13129919 (2003) |
| **KRE-203** | ***DNM1*** | p.Gly359Ala (c.1076G>C) | Synaptic & Cytoskeleton | DEE31 (DNM1 Encephalopathy / Infantile Spasms… | De novo AD | Dom.-Neg. | Infantile (1–12 mo) | 1 | Highly drug-resistant vesicle-fission encephalopathy; ketogenic diet, vigabatrin/ACTH for infanti… | 28679690 (2017) |
| **KRE-204** | ***WWOX*** | p.Pro47Thr (c.139C>A) | Chromatin & NDD | SCAR12 (Autosomal Recessive Spinocerebellar A… | AR | LoF | Infantile (1–12 mo) | 4 | Standard broad-spectrum ASMs (valproate, levetiracetam, lamotrigine, clobazam) for childhood-onse… | 24369382 (2014) |
| **KRE-205** | ***TRPM3*** | p.Val1002Met (c.3004G>A) | Ligand-Gated Channel | TRPM3-Related Developmental and Epileptic Enc… | De novo AD | GoF | Early Child. (1–5 yr) | 16 | Primidone (direct TRPM3 channel antagonist) demonstrated marked reduction in seizure burden and i… | 31278385 (2019) |
| **KRE-206** | ***NALCN*** | p.Tyr578Ser (c.1733A>C) | Na+ Channel | CLIFAHDD Syndrome (Congenital Contractures of… | De novo AD | GoF | Infantile (1–12 mo) | 1 | No approved selective NALCN blocker; supportive ASM management (valproate, levetiracetam, benzodi… | 25683120 (2015) |
| **KRE-207** | ***CLCN6*** | p.Tyr553Cys (c.1658A>G) | Pumps & Transporters | CLCN6-Related Early-Onset Neurodegeneration w… | De novo AD | GoF | Infantile (1–12 mo) | 3 | No disease-modifying ClC-6 inhibitor currently available; supportive antiepileptic therapy, proac… | 33217316 (2020) |
| **KRE-208** | ***KCNJ11*** | p.Val59Gly (c.176T>G) | K+ & HCN Channel | DEND Syndrome (Developmental Delay, Epilepsy… | De novo AD | GoF | Infantile (1–12 mo) | 2 | High-dose oral sulfonylureas (glibenclamide/glyburide) bind SUR1 to close mutant K_ATP channels A… | 15115830 (2004) |
| **KRE-209** | ***ABCC8*** | p.Phe132Leu (c.394T>C) | Pumps & Transporters | ABCC8-Related DEND Syndrome (Developmental De… | De novo AD | GoF | Infantile (1–12 mo) | 1 | Oral sulfonylureas (glibenclamide/glyburide) directly bind SUR1 to force K_ATP channel closure, e… | 16613899 (2006) |
| **KRE-210** | ***GRIA1*** | p.Ala636Thr (c.1906G>A) | Ligand-Gated Channel | GRIA1-Related Neurodevelopmental Disorder wit… | De novo AD | GoF | Early Child. (1–5 yr) | 3 | Perampanel (selective non-competitive AMPA receptor antagonist) directly counteracts GluA1 gain-o… | 35675825 (2022) |
| **KRE-211** | ***GRIA4*** | p.Ala644Val (c.1931C>T) | Ligand-Gated Channel | GRIA4-Related Neurodevelopmental Disorder wit… | De novo AD | GoF | Early Child. (1–5 yr) | 1 | Perampanel (selective non-competitive AMPA receptor antagonist) is a mechanistically targeted the… | 29220673 (2017) |
| **KRE-212** | ***SLC6A8*** | p.Phe408del (c.1222_1224del) | Pumps & Transporters | X-Linked Cerebral Creatine Transporter Defici… | XLR | LoF | Early Child. (1–5 yr) | 7 | Oral creatine monohydrate +/- L-arginine and L-glycine supplementation is generally ineffective i… | 23644449 (2013) |
| **KRE-213** | ***ATP6V0C*** | p.Leu150Phe (c.448C>T) | Pumps & Transporters | ATP6V0C-Related Neurodevelopmental Disorder w… | De novo AD | LoF | Infantile (1–12 mo) | 3 | No V-ATPase-specific targeted drug yet; empirical broad-spectrum ASMs (levetiracetam, valproate… | 36074901 (2023) |
| **KRE-214** | ***CACNA1C*** | p.Gly406Arg (c.1216G>A) | Ca2+ Channel | Timothy Syndrome Type 1 (Long QT Syndrome Typ… | De novo AD | GoF | Infantile (1–12 mo) | 17 | Avoid QT-prolonging medications; beta-blockers (propranolol/nadolol) and mexiletine/ranolazine fo… | 15479639 (2004) |
| **KRE-215** | ***CACNA1D*** | p.Gly403Asp (c.1208G>A) | Ca2+ Channel | PASNA Syndrome (Primary Aldosteronism, Seizur… | De novo AD | GoF | Infantile (1–12 mo) | 1 | Dihydropyridine L-type Ca2+ channel blockers (amlodipine, nifedipine, or higher-affinity Cav1.3 b… | 23913001 (2013) |
| **KRE-216** | ***KCNK4*** | p.Ala172Glu (c.515C>A) | K+ & HCN Channel | FHEIG Syndrome (Facial Dysmorphism, Hypertric… | De novo AD | GoF | Early Child. (1–5 yr) | 2 | No selective TRAAK channel blocker clinically approved; manage seizures with broad-spectrum ASMs… | 30290154 (2018) |
| **KRE-217** | ***SCN1A*** | p.Arg1407Ter (c.4219C>T) | Na+ Channel | Dravet Syndrome (Severe Myoclonic Epilepsy in… | De novo AD | Haploinsuff. | Infantile (1–12 mo) | 3 | STRICTLY AVOID sodium channel blockers (carbamazepine, oxcarbazepine, lamotrigine, phenytoin), wh… | 11940708 (2002) |
| **KRE-218** | ***SCN2A*** | p.Val261Met (c.781G>A) | Na+ Channel | Self-Limited (Benign) Familial Neonatal-Infan… | AD | GoF | Neonatal (<1 mo) | 5 | Sodium channel blockers (oxcarbazepine, carbamazepine, phenytoin, lacosamide) are highly effectiv… | 28379373 (2017) |
| **KRE-219** | ***SCN8A*** | p.Arg1872Gln (c.5615G>A) | Na+ Channel | SCN8A-Related Developmental and Epileptic Enc… | De novo AD | GoF | Infantile (1–12 mo) | 24 | High-dose sodium channel blockers (oxcarbazepine, carbamazepine, phenytoin, lacosamide) are prefe… | 26900580 (2016) |
| **KRE-220** | ***KCNQ2*** | p.Arg201His (c.602G>A) | K+ & HCN Channel | KCNQ2 Gain-of-Function Neonatal Encephalopath… | De novo AD | GoF | Neonatal (<1 mo) | 3 | AVOID Kv7 openers (retigabine/ezogabine) which worsen GoF; do not overtreat nonepileptic startle… | 28139826 (2017) |
| **KRE-221** | ***KCNT1*** | p.Ala934Thr (c.2800G>A) | K+ & HCN Channel | Epilepsy of Infancy with Migrating Focal Seiz… | De novo AD | GoF | Infantile (1–12 mo) | 5 | Quinidine (off-label KCNT1 channel blocker) reduces mutant current in vitro with variable clinica… | 29196579 (2018) |
| **KRE-222** | ***KCNA2*** | p.Leu298Phe (c.894G>T) | K+ & HCN Channel | KCNA2 Gain-of-Function Developmental and Epil… | De novo AD | GoF | Infantile (1–12 mo) | 1 | 4-Aminopyridine (4-AP / dalfampridine, a direct Kv1.2 potassium channel blocker) is targeted prec… | 25751627 (2015) |
| **KRE-223** | ***KCNB1*** | p.Arg306Cys (c.916C>T) | K+ & HCN Channel | KCNB1-Related Developmental and Epileptic Enc… | De novo AD | LoF | Early Child. (1–5 yr) | 2 | No approved Kv2.1-specific modulator; broad-spectrum ASMs (valproate, levetiracetam, clobazam, AC… | 28806457 (2017) |
| **KRE-224** | ***CACNA1A*** | p.Arg1349Gln (c.4046G>A) | Ca2+ Channel | CACNA1A-Related Developmental and Epileptic E… | De novo AD | GoF | Infantile (1–12 mo) | 2 | Prompt emergency corticosteroid/mannitol protocol for trauma- or fever-triggered severe hemiplegi… | 27476654 (2016) |
| **KRE-225** | ***GABRA1*** | p.Arg112Gln (c.335G>A) | Ligand-Gated Channel | GABRA1-Related Developmental and Epileptic En… | De novo AD | LoF | Infantile (1–12 mo) | 3 | GABAergic-enhancing ASMs (valproate, clobazam, stiripentol, vigabatrin for spasms, phenobarbital)… | 27521439 (2016) |
| **KRE-226** | ***GABRG2*** | p.Gln390Ter (c.1168C>T) | Ligand-Gated Channel | GEFS+ Spectrum and Dravet Syndrome (Severe My… | AD | Dom.-Neg. | Infantile (1–12 mo) | 3 | GABAergic potentiators (valproate, clobazam, stiripentol) and fever prophylaxis; avoid sodium cha… | 11748509 (2002) |
| **KRE-227** | ***GRIN2B*** | p.Arg540His (c.1619G>A) | Ligand-Gated Channel | GRIN2B-Related Neurodevelopmental Disorder wi… | De novo AD | GoF | Child./Adol. (>5 yr) | 2 | Memantine (uncompetitive NMDA receptor open-channel blocker) evaluated as precision therapy for f… | 24339402 (2014) |
| **KRE-228** | ***SLC6A1*** | p.Val342Met (c.1024G>A) | Pumps & Transporters | SLC6A1-Related Myoclonic-Atonic Epilepsy (EMA… | AD | LoF | Early Child. (1–5 yr) | 10 | Valproate, ethosuximide, lamotrigine, and ketogenic diet are most effective; AVOID tiagabine (dir… | 29315614 (2018) |
| **KRE-229** | ***SYT1*** | p.Ile368Thr (c.1103T>C) | Synaptic & Cytoskeleton | Baker-Gordon Syndrome (SYT1-Associated Neurod… | De novo AD | Dom.-Neg. | Infantile (1–12 mo) | 5 | Supportive neurodevelopmental and movement disorder management; avoid overtreatment of non-epilep… | 30107533 (2018) |
| **KRE-230** | ***VAMP2*** | p.Phe77Ser (c.230T>C) | Synaptic & Cytoskeleton | Neurodevelopmental Disorder with Hypotonia an… | De novo AD | Dom.-Neg. | Neonatal (<1 mo) | 1 | Broad-spectrum antiseizure therapy tailored to focal/generalized seizures alongside intensive ear… | 30929742 (2019) |
| **KRE-231** | ***CPLX1*** | p.Cys105Ter (c.315C>A) | Synaptic & Cytoskeleton | Developmental and Epileptic Encephalopathy 63… | AR | LoF | Infantile (1–12 mo) | 2 | Antimyoclonic antiseizure regimens (valproate, levetiracetam, benzodiazepines, zonisamide, ketoge… | 28422131 (2017) |
| **KRE-232** | ***AP2M1*** | p.Arg170Trp (c.508C>T) | Synaptic & Cytoskeleton | Developmental and Epileptic Encephalopathy 60… | De novo AD | LoF | Early Child. (1–5 yr) | 4 | Broad-spectrum ASMs effective in myoclonic-atonic epilepsy (valproate, ethosuximide, clobazam, le… | 31104773 (2019) |
| **KRE-233** | ***DHDDS*** | p.Arg211Gln (c.632G>A) | Synaptic & Cytoskeleton | Developmental Delay and Seizures with or with… | De novo AD | Dom.-Neg. | Early Child. (1–5 yr) | 11 | Antimyoclonic agents (valproate, levetiracetam, clonazepam, zonisamide, perampanel) for cortical… | 34382076 (2022) |
| **KRE-234** | ***NUS1*** | p.Asp248Alafs*4 (c.743delA) | Synaptic & Cytoskeleton | Intellectual Developmental Disorder, Autosoma… | De novo AD | Haploinsuff. | Infantile (1–12 mo) | 1 | Broad-spectrum antimyoclonic ASMs (valproate, levetiracetam, clonazepam, ethosuximide for absence… | 29100083 (2017) |
| **KRE-235** | ***DYNC1H1*** | p.Arg1962Cys (c.5884C>T) | Synaptic & Cytoskeleton | Cortical Dysplasia, Complex, with Other Brain… | De novo AD | Dom.-Neg. | Infantile (1–12 mo) | 3 | Broad-spectrum ASMs for focal and epileptic spasms (vigabatrin/ACTH for infantile spasms; levetir… | 23603762 (2013) |
| **KRE-236** | ***KIF5C*** | p.Glu237Lys (c.709G>A) | Synaptic & Cytoskeleton | Cortical Dysplasia, Complex, with Other Brain… | De novo AD | Dom.-Neg. | Infantile (1–12 mo) | 4 | Early broad-spectrum antiseizure therapy (levetiracetam, valproate, clobazam, vigabatrin/ACTH if… | 29048727 (2017) |
| **KRE-237** | ***TUBB2A*** | p.Ala248Val (c.743C>T) | Synaptic & Cytoskeleton | Cortical Dysplasia, Complex, with Other Brain… | De novo AD | Dom.-Neg. | Infantile (1–12 mo) | 1 | Standard first-line infantile spasms therapy (ACTH/prednisolone or vigabatrin) followed by broad… | 24702957 (2014) |
| **KRE-238** | ***TUBG1*** | p.Leu387Pro (c.1160T>C) | Synaptic & Cytoskeleton | Cortical Dysplasia, Complex, with Other Brain… | De novo AD | Dom.-Neg. | Infantile (1–12 mo) | 2 | Broad-spectrum ASMs (levetiracetam, valproate, topiramate, clobazam) and vigabatrin/ACTH for infa… | 23603762 (2013) |
| **KRE-239** | ***ADGRG1*** | p.Arg565Trp (c.1693C>T) | Synaptic & Cytoskeleton | Bilateral Frontoparietal Polymicrogyria (BFPP) | AR | LoF | Early Child. (1–5 yr) | 4 | Broad-spectrum ASMs for focal and Lennox-Gastaut-spectrum seizures (valproate, lamotrigine, cloba… | 15044805 (2004) |
| **KRE-240** | ***COL4A1*** | p.Gly1236Arg (c.3706G>A) | Synaptic & Cytoskeleton | COL4A1-Related Brain Small-Vessel Disease / P… | AD | Dom.-Neg. | Variable | 4 | Targeted focal antiseizure medications (oxcarbazepine, levetiracetam, lacosamide; vigabatrin/ACTH… | 15905400 (2005) |
| **KRE-241** | ***OCLN*** | p.Phe219Ser (c.656T>C) | Synaptic & Cytoskeleton | Band-Like Calcification with Simplified Gyrat… | AR | LoF | Neonatal (<1 mo) | 1 | Early-life broad-spectrum antiseizure polytherapy (phenobarbital, levetiracetam, topiramate, viga… | 20727516 (2010) |
| **KRE-242** | ***WDR62*** | p.Val1402Glyfs*12 (c.4205_4208del) | Synaptic & Cytoskeleton | Microcephaly 2, Primary, Autosomal Recessive… | AR | LoF | Infantile (1–12 mo) | 2 | Standard broad-spectrum antiseizure therapy tailored to focal, generalized, or infantile spasm se… | 20729831 (2010) |
| **KRE-243** | ***ACTG1*** | p.Thr203Met (c.608C>T) | Synaptic & Cytoskeleton | Baraitser-Winter Cerebrofrontofacial Syndrome… | De novo AD | GoF | Early Child. (1–5 yr) | 1 | Broad-spectrum ASMs (valproate, levetiracetam, lamotrigine, clobazam) for generalized and focal s… | 22366783 (2012) |
| **KRE-244** | ***FGF13*** | p.Arg11Cys (c.31C>T) | Synaptic & Cytoskeleton | Developmental and Epileptic Encephalopathy 90… | XLD | GoF | Infantile (1–12 mo) | 5 | Mechanistic sodium channel blockers (phenytoin, carbamazepine, oxcarbazepine, lacosamide, lamotri… | 33245860 (2021) |
| **KRE-245** | ***STXBP1*** | p.Arg406Cys (c.1216C>T) | Synaptic & Cytoskeleton | STXBP1 Encephalopathy / Developmental and Epi… | De novo AD | Dom.-Neg. | Neonatal (<1 mo) | 4 | Levetiracetam, valproate, clobazam, vigabatrin/ACTH (for spasms), and ketogenic diet; chemical ch… | 35190816 (2022) |
| **KRE-246** | ***SYNGAP1*** | p.Arg1240Ter (c.3718C>T) | Synaptic & Cytoskeleton | SYNGAP1 Developmental and Epileptic Encephalo… | De novo AD | Haploinsuff. | Early Child. (1–5 yr) | 3 | Broad-spectrum generalized ASMs (valproate, lamotrigine, ethosuximide, clobazam, cannabidiol) for… | 30541864 (2019) |
| **KRE-247** | ***CDKL5*** | p.Arg134Ter (c.400C>T) | Chromatin & NDD | CDKL5 Deficiency Disorder (CDD / Developmenta… | XLD | LoF | Infantile (1–12 mo) | 6 | FDA-approved ganaxolone (neuroactive steroid GABAA positive allosteric modulator specifically app… | 33047306 (2021) |
| **KRE-248** | ***GNAO1*** | p.Glu246Lys (c.736G>A) | Synaptic & Cytoskeleton | GNAO1 Encephalopathy (DEE17 / Neurodevelopmen… | De novo AD | Mixed LoF/GoF | Infantile (1–12 mo) | 5 | Dual management of epilepsy (topiramate, levetiracetam, clobazam, vigabatrin/ACTH for spasms) and… | 30682224 (2019) |
| **KRE-249** | ***PCDH19*** | p.Asn557Lys (c.1671C>G) | Synaptic & Cytoskeleton | PCDH19 Girls Clustering Epilepsy (Development… | XL (Cell. Interf.) | LoF | Infantile (1–12 mo) | 4 | Clobazam and bromide (highest responder rates for cluster prophylaxis), aggressive acute cluster… | 21053371 (2011) |
| **KRE-250** | ***FOXG1*** | p.Gln86Profs*35 (c.256dupC) | Chromatin & NDD | FOXG1 Syndrome (Congenital Rett-Like Hyperkin… | De novo AD | Haploinsuff. | Infantile (1–12 mo) | 5 | Broad-spectrum ASMs (valproate, levetiracetam, clobazam, vigabatrin/ACTH for spasms) for epilepsy… | 30533527 (2018) |
| **KRE-251** | ***TUBA1A*** | p.Arg264Cys (c.790C>T) | Synaptic & Cytoskeleton | Lissencephaly 3 (LIS3 / TUBA1A-Associated Tub… | De novo AD | LoF | Infantile (1–12 mo) | 10 | Vigabatrin or hormonal therapy (ACTH/prednisolone) for infantile spasms; broad-spectrum ASMs (lev… | 30744660 (2019) |
| **KRE-252** | ***DCX*** | p.Arg186His (c.557G>A) | Synaptic & Cytoskeleton | X-Linked Lissencephaly 1 (Males) / Subcortica… | XLD | LoF | Early Child. (1–5 yr) | 4 | Broad-spectrum ASMs (valproate, lamotrigine, levetiracetam, clobazam, topiramate) for multifocal… | 23365099 (2013) |
| **KRE-253** | ***AMT*** | p.Arg320His (c.959G>A) | Mito., Metabolic & PME | Nonketotic Hyperglycinemia (Glycine Encephalo… | AR | LoF | Neonatal (<1 mo) | 12 | Sodium benzoate (glycine conjugation and urinary excretion) combined with NMDA receptor antagonis… | 27362913 (2017) |
| **KRE-254** | ***SUOX*** | p.Arg217Gln (c.650G>A) | Mito., Metabolic & PME | Isolated Sulfite Oxidase Deficiency (ISOD) | AR | LoF | Neonatal (<1 mo) | 3 | Low-protein diet restricted in sulfur-containing amino acids (methionine and cysteine) may attenu… | 9600976 (1998) |
| **KRE-255** | ***MOCS2*** | p.Glu168Lys (c.502G>A) | Mito., Metabolic & PME | Molybdenum Cofactor Deficiency Type B (MoCD T… | AR | LoF | Neonatal (<1 mo) | 2 | Supportive ASM management and sulfur-amino-acid restricted diet in attenuated cases; critically… | 10053004 (1999) |
| **KRE-256** | ***BCKDK*** | p.Arg156Ter (c.466C>T) | Mito., Metabolic & PME | Branched-Chain Ketoacid Dehydrogenase Kinase… | AR | LoF | Early Child. (1–5 yr) | 2 | High-protein diet combined with targeted oral branched-chain amino acid (BCAA: leucine, isoleucin… | 22956686 (2012) |
| **KRE-257** | ***PIGV*** | p.Ala341Glu (c.1022C>A) | Mito., Metabolic & PME | Hyperphosphatasia with Impaired Intellectual… | AR | LoF | Infantile (1–12 mo) | 17 | Empirical trial of pyridoxine (vitamin B6) — GPI-anchored tissue-nonspecific alkaline phosphatase… | 20802478 (2010) |
| **KRE-258** | ***PIGO*** | p.Leu957Phe (c.2869C>T) | Mito., Metabolic & PME | Hyperphosphatasia with Impaired Intellectual… | AR | LoF | Infantile (1–12 mo) | 2 | Trial of high-dose pyridoxine (vitamin B6) to bypass impaired TNAP-mediated PLP transport across… | 22683086 (2012) |
| **KRE-259** | ***PIGW*** | p.Thr71Pro (c.211A>C) | Mito., Metabolic & PME | GPI Biosynthesis Defect 11 (HPMRS5 / PIGW-Rel… | AR | LoF | Infantile (1–12 mo) | 1 | First-line West syndrome therapies (ACTH, vigabatrin) plus empirical trial of pyridoxine/PLP give… | 24367057 (2014) |
| **KRE-260** | ***PGAP3*** | p.Gly92Asp (c.275G>A) | Mito., Metabolic & PME | Hyperphosphatasia with Impaired Intellectual… | AR | LoF | Early Child. (1–5 yr) | 3 | Broad-spectrum ASMs (valproate, levetiracetam, clobazam) for myoclonic/tonic-clonic seizures; con… | 24439297 (2014) |
| **KRE-261** | ***PMM2*** | p.Arg141His (c.422G>A) | Mito., Metabolic & PME | PMM2-CDG (Congenital Disorder of Glycosylatio… | AR | LoF | Early Child. (1–5 yr) | 43 | Acetazolamide (carbonic anhydrase inhibitor / CaV2.1 modulation) has shown clinical benefit for c… | 9140401 (1997) |
| **KRE-262** | ***ALG1*** | p.Ser258Leu (c.773C>T) | Mito., Metabolic & PME | ALG1-CDG (Congenital Disorder of Glycosylatio… | AR | LoF | Infantile (1–12 mo) | 15 | Supportive multi-drug ASM management (benzodiazepines, levetiracetam, topiramate, ketogenic diet… | 26931382 (2016) |
| **KRE-263** | ***PPT1*** | p.Arg122Trp (c.364A>T) | Mito., Metabolic & PME | CLN1 Disease (Infantile Neuronal Ceroid Lipof… | AR | LoF | Infantile (1–12 mo) | 40 | Antimyoclonic ASMs (valproate, levetiracetam, clonazepam, zonisamide, perampanel); AVOID sodium-c… | 7637805 (1995) |
| **KRE-264** | ***CLN5*** | p.Tyr392Ter (c.1175_1176delAT) | Mito., Metabolic & PME | CLN5 Disease (Finnish Variant Late-Infantile… | AR | LoF | Early Child. (1–5 yr) | 30 | Antimyoclonic ASMs (valproate, levetiracetam, clonazepam, topiramate, perampanel); AVOID phenytoi… | 9662406 (1998) |
| **KRE-265** | ***CLN8*** | p.Arg24Gly (c.70C>G) | Mito., Metabolic & PME | Northern Epilepsy (Progressive Epilepsy with… | AR | LoF | Child./Adol. (>5 yr) | 22 | Clonazepam is classically the most effective ASM for controlling tonic-clonic seizures in Norther… | 10508524 (1999) |
| **KRE-266** | ***NEU1*** | p.Ser182Gly (c.544A>G) | Mito., Metabolic & PME | Sialidosis Type I (Cherry-Red Spot Myoclonus… | AR | LoF | Child./Adol. (>5 yr) | 17 | Antimyoclonic regimen combining perampanel, levetiracetam, clonazepam, valproate, piracetam, or z… | 19473359 (2009) |
| **KRE-267** | ***MDH2*** | p.Pro133Leu (c.398C>T) | Mito., Metabolic & PME | Developmental and Epileptic Encephalopathy 51… | AR | LoF | Infantile (1–12 mo) | 3 | Ketogenic diet (provides alternative acetyl-CoA/ketone body fuel bypassing impaired glycolysis-to… | 27989324 (2017) |
| **KRE-268** | ***GOT2*** | p.Arg337Gly (c.1009C>G) | Mito., Metabolic & PME | Developmental and Epileptic Encephalopathy 82… | AR | LoF | Infantile (1–12 mo) | 1 | Targeted oral combination therapy with high-dose pyridoxine (vitamin B6, cofactor for residual GO… | 31422819 (2019) |
| **KRE-269** | ***AARS1*** | p.Arg751Gly (c.2251A>G) | Mito., Metabolic & PME | Developmental and Epileptic Encephalopathy 29… | AR | LoF | Infantile (1–12 mo) | 3 | Supportive broad-spectrum ASM therapy (levetiracetam, clobazam, valproate, topiramate); multidisc… | 25817015 (2015) |
| **KRE-270** | ***RARS2*** | p.Arg469His (c.1406G>A) | Mito., Metabolic & PME | Pontocerebellar Hypoplasia Type 6 (PCH6 / RAR… | AR | LoF | Neonatal (<1 mo) | 2 | Mitochondrial supportive cocktail (coenzyme Q10, riboflavin, L-carnitine), non-valproate broad-sp… | 22569581 (2013) |
| **KRE-271** | ***SLC2A1*** | p.Arg126Cys (c.376C>T) | Pumps & Transporters | GLUT1 Deficiency Syndrome 1 (De Vivo Disease) | De novo AD | Haploinsuff. | Infantile (1–12 mo) | 10 | Ketogenic diet therapy (classic 4:1 or 3:1 ketogenic diet or modified Atkins diet) is the definit… | 20129935 (2010) |
| **KRE-272** | ***ALDH7A1*** | p.Arg110Ter (c.328C>T) | Mito., Metabolic & PME | Pyridoxine-Dependent Epilepsy (PDE-ALDH7A1 /… | AR | LoF | Neonatal (<1 mo) | 10 | Lifelong pharmacologic pyridoxine (vitamin B6; 100 mg IV acutely followed by 15–30 mg/kg/day oral… | 30043187 (2019) |
| **KRE-273** | ***PNPO*** | p.Arg95Cys (c.283C>T) | Mito., Metabolic & PME | Pyridox(am)ine 5'-Phosphate Oxidase (PNPO) De… | AR | LoF | Neonatal (<1 mo) | 8 | Lifelong oral pyridoxal 5'-phosphate (PLP, 30–60 mg/kg/day divided every 4–6 hours) is life-savin… | 24645144 (2014) |
| **KRE-274** | ***EPM2A*** | p.Gly279Ser (c.835G>A) | Mito., Metabolic & PME | Lafora Progressive Myoclonus Epilepsy (EPM2A… | AR | LoF | Child./Adol. (>5 yr) | 12 | Antimyoclonic ASM combinations (perampanel, valproate, levetiracetam, clonazepam, zonisamide, bri… | 12019207 (2002) |
| **KRE-275** | ***NHLRC1*** | p.Asp146Asn (c.436G>A) | Mito., Metabolic & PME | Lafora Progressive Myoclonus Epilepsy — Late… | AR | LoF | Child./Adol. (>5 yr) | 15 | Antimyoclonic therapy with perampanel, valproate, levetiracetam, clonazepam, or zonisamide plus m… | 25524056 (2014) |
| **KRE-276** | ***POLG*** | p.Gly848Ser (c.2542G>A) | Mito., Metabolic & PME | Alpers-Huttenlocher Syndrome (Hepatocerebral… | AR | LoF | Early Child. (1–5 yr) | 25 | ABSOLUTE CONTRAINDICATION to sodium valproate (valproic acid precipitates fulminant, often fatal… | 16177225 (2005) |
| **KRE-277** | ***SETD1B*** | p.Arg1842Trp (c.5524C>T) | Chromatin & NDD | SETD1B-related Intellectual Disability with S… | De novo AD | LoF | Early Child. (1–5 yr) | 2 | No gene-targeted therapy; valproate, ethosuximide, or levetiracetam are commonly used for general… | 29322246 (2018) |
| **KRE-278** | ***KMT2D*** | p.Gln4074Ter (c.12220C>T) | Chromatin & NDD | Kabuki Syndrome Type 1 (KABUK1) with Focal Ep… | De novo AD | Haploinsuff. | Child./Adol. (>5 yr) | 1 | Standard focal anti-seizure medications (carbamazepine, levetiracetam, valproate) generally effec… | 28404210 (2017) |
| **KRE-279** | ***KDM5C*** | p.Ala388Pro (c.1162G>C) | Chromatin & NDD | Claes-Jensen X-Linked Syndromic Intellectual… | XLR | LoF | Variable | 4 | No targeted epigenetic therapy; broad-spectrum anti-seizure medications (valproate, levetiracetam… | 15586325 (2005) |
| **KRE-280** | ***SMARCA2*** | p.Arg1159Gln (c.3476G>A) | Chromatin & NDD | Nicolaides-Baraitser Syndrome (NCBRS) | De novo AD | Dom.-Neg. | Early Child. (1–5 yr) | 3 | No disease-modifying therapy; seizures are often drug-resistant and require individualized polyth… | 22366787 (2012) |
| **KRE-281** | ***CREBBP*** | p.Arg1868Trp (c.5602C>T) | Chromatin & NDD | Menke-Hennekam Syndrome Type 1 (MKHK1) | De novo AD | GoF | Variable | 5 | Supportive neurodevelopmental care and standard anti-seizure medications guided by seizure semiol… | 30892814 (2019) |
| **KRE-282** | ***EHMT1*** | p.Arg1137Ter (c.3409C>T) | Chromatin & NDD | Kleefstra Syndrome Type 1 (KLEFS1) | De novo AD | Haploinsuff. | Early Child. (1–5 yr) | 2 | Standard anti-seizure medications (valproate, levetiracetam); proactive monitoring for adolescent… | 16826528 (2006) |
| **KRE-283** | ***DDX3X*** | p.Arg376Cys (c.1126C>T) | Chromatin & NDD | DDX3X-Related Neurodevelopmental Disorder (Sn… | XLD | Dom.-Neg. | Early Child. (1–5 yr) | 3 | Standard anti-seizure therapy tailored to seizure type; close MRI surveillance for polymicrogyria… | 26235985 (2015) |
| **KRE-284** | ***HNRNPH2*** | p.Arg206Trp (c.616C>T) | Chromatin & NDD | Bain-Type X-Linked Syndromic Intellectual Dev… | XLD | GoF | Early Child. (1–5 yr) | 16 | No targeted therapy; standard anti-seizure medications (levetiracetam, valproate, clobazam) for s… | 27545675 (2016) |
| **KRE-285** | ***HUWE1*** | p.Gly4310Arg (c.12928G>C) | Chromatin & NDD | HUWE1-Related X-Linked Syndromic Intellectual… | XLD | LoF | Early Child. (1–5 yr) | 5 | Supportive neurodevelopmental and symptomatic seizure management with broad-spectrum anti-seizure… | 27130160 (2016) |
| **KRE-286** | ***PTEN*** | p.Arg130Gln (c.389G>A) | mTOR & GATOR1 | PTEN Hamartoma Tumor Syndrome (PHTS) with Foc… | AD | LoF | Infantile (1–12 mo) | 3 | Early surgical resection evaluation for focal cortical dysplasia; mTORC1 inhibitors (sirolimus/ev… | 22327138 (2012) |
| **KRE-287** | ***WDR45*** | p.Arg134Ter (c.400C>T) | Mito., Metabolic & PME | Beta-Propeller Protein-Associated Neurodegene… | XLD | LoF | Infantile (1–12 mo) | 4 | Standard ASMs (valproate, levetiracetam, vigabatrin/ACTH for infantile spasms) during childhood e… | 23687123 (2013) |
| **KRE-288** | ***PPP2R5D*** | p.Glu198Lys (c.592G>A) | Chromatin & NDD | Houge-Janssens Syndrome Type 1 / Jordan's Syn… | De novo AD | Dom.-Neg. | Early Child. (1–5 yr) | 15 | Standard anti-seizure therapy (levetiracetam, valproate, lamotrigine); emerging preclinical inter… | 26168268 (2015) |
| **KRE-289** | ***CSNK2B*** | p.Asp32His (c.94G>C) | Chromatin & NDD | Poirier-Bienvenu Neurodevelopmental Syndrome… | De novo AD | LoF | Infantile (1–12 mo) | 4 | Levetiracetam, valproate, and clobazam are most frequently effective; some POBINDS patients achie… | 34041744 (2021) |
| **KRE-290** | ***CSNK2A1*** | p.Lys198Arg (c.593A>G) | Chromatin & NDD | Okur-Chung Neurodevelopmental Syndrome (OCNDS) | De novo AD | Mixed LoF/GoF | Early Child. (1–5 yr) | 8 | Standard anti-seizure medications (levetiracetam, valproate, lamotrigine) for seizures; multidisc… | 27048600 (2016) |
| **KRE-291** | ***CUX2*** | p.Glu590Lys (c.1768G>A) | Chromatin & NDD | Developmental and Epileptic Encephalopathy 67… | De novo AD | GoF | Early Child. (1–5 yr) | 9 | Valproate, ethosuximide, clobazam, and ketogenic diet frequently trialed for myoclonic/absence/Le… | 29630738 (2018) |
| **KRE-292** | ***SPATA5*** | p.Asp628Gly (c.1883A>G) | Mito., Metabolic & PME | Neurodevelopmental Disorder with Hearing Loss… | AR | LoF | Infantile (1–12 mo) | 3 | Supportive multi-modal therapy including broad-spectrum ASMs (vigabatrin/ACTH for spasms, valproa… | 26299366 (2015) |
| **KRE-293** | ***SAMD12*** | p.(=) [Intron 4 (TTTCA)n/(TTTTA)n] (Int… | Mito., Metabolic & PME | Benign Adult Familial Myoclonic Epilepsy Type… | AD | GoF | Child./Adol. (>5 yr) | 82 | Valproate, clonazepam, levetiracetam, and perampanel are highly effective for cortical tremor and… | 29507423 (2018) |
| **KRE-294** | ***MECP2*** | p.Arg255Ter (c.763C>T) | Chromatin & NDD | Classic Rett Syndrome (RTT) | XLD | LoF | Early Child. (1–5 yr) | 80 | FDA-approved trofinetide (IGF-1 analog) for core Rett symptoms; valproate, lamotrigine, levetirac… | 24399845 (2014) |
| **KRE-295** | ***CHD2*** | p.Glu1412Glyfs*64 (c.4233_4236del) | Chromatin & NDD | Developmental and Epileptic Encephalopathy 94… | De novo AD | Haploinsuff. | Early Child. (1–5 yr) | 2 | Valproate, levetiracetam, clobazam, and ethosuximide; blue-tinted optical lenses / photic avoidan… | 23708187 (2013) |
| **KRE-296** | ***DEPDC5*** | p.Arg239Ter (c.715C>T) | mTOR & GATOR1 | Familial Focal Epilepsy with Variable Foci Ty… | AD | Haploinsuff. | Variable | 6 | Early presurgical evaluation for FCD lesionectomy (high surgical cure rate in MRI-positive FCD)… | 25623524 (2015) |
| **KRE-297** | ***MTOR*** | p.Glu1799Lys (c.5395G>A) | mTOR & GATOR1 | Smith-Kingsmore Syndrome (SKS / MINDS) | De novo AD | GoF | Early Child. (1–5 yr) | 30 | Targeted mTORC1 inhibition with rapamycin/sirolimus or everolimus is actively evaluated for refra… | 34032352 (2021) |
| **KRE-298** | ***TSC1*** | p.Arg692Ter (c.2074C>T) | mTOR & GATOR1 | Tuberous Sclerosis Complex Type 1 (TSC1) | AD | LoF | Infantile (1–12 mo) | 10 | Vigabatrin is first-line precision therapy for TSC-associated infantile spasms (and preventive pr… | 11112665 (2001) |
| **KRE-299** | ***TSC2*** | p.Arg1743Trp (c.5227C>T) | mTOR & GATOR1 | Tuberous Sclerosis Complex Type 2 (TSC2) | AD | LoF | Infantile (1–12 mo) | 57 | Vigabatrin is first-line precision therapy for infantile spasms (and preventive pre-symptomatic t… | 15798777 (2005) |
| **KRE-300** | ***TBC1D24*** | p.Arg242Cys (c.724C>T) | Synaptic & Cytoskeleton | DOORS Syndrome (Deafness, Onychodystrophy, Os… | AR | LoF | Infantile (1–12 mo) | 4 | Broad-spectrum anti-seizure therapy (valproate, levetiracetam, clobazam, phenobarbital) and ketog… | 24291220 (2014) |

**Supplementary Table S2: Complete Gene-Level Summary of All 213 Indexed Epilepsy Genes**

Aggregated locus-level catalog of all 213 unique epilepsy-associated genes indexed in Release v2.4, ranked by total documented clinical cases descending.

| **#** | **Gene** | **Molecular Class** | **UniProt** | **RefSeq Transcript** | **Variants** | **Cases** | **Biophysical Mechanism(s)** | **Age-of-Onset Band(s)** | **Curated KRE IDs** |
| --- | --- | --- | --- | --- | --- | --- | --- | --- | --- |
| 1 | ***TSC2*** | mTOR & GATOR1 | P49815 | NM_000548.5 | 3 | 207 | LoF | Infantile (1–12 mo) | KRE-046, KRE-047, KRE-299 |
| 2 | ***MECP2*** | Chromatin & NDD | P51608 | NM_004992.4 | 3 | 163 | LoF | Early Child. (1–5 yr) | KRE-086, KRE-087, KRE-294 |
| 3 | ***SAMD12*** | Mito., Metabolic & PME | Q8N8I0 | NM_207506.3 | 1 | 82 | GoF | Child./Adol. (>5 yr) | KRE-293 |
| 4 | ***POLG*** | Mito., Metabolic & PME | P54098 | NM_002693.3 | 3 | 78 | LoF | Early Child. (1–5 yr), Variable | KRE-081, KRE-082, KRE-276 |
| 5 | ***ALDH7A1*** | Mito., Metabolic & PME | P49419 | NM_001182.5 | 2 | 69 | LoF | Neonatal (<1 mo) | KRE-052, KRE-272 |
| 6 | ***PDHA1*** | Mito., Metabolic & PME | P08559 | NM_000284.4 | 1 | 68 | LoF | Infantile (1–12 mo) | KRE-173 |
| 7 | ***CSTB*** | Mito., Metabolic & PME | P04080 | NM_000100.4 | 1 | 66 | LoF | Child./Adol. (>5 yr) | KRE-085 |
| 8 | ***ATP1A3*** | Pumps & Transporters | P13637 | NM_152296.5 | 2 | 55 | LoF | Infantile (1–12 mo) | KRE-062, KRE-063 |
| 9 | ***SCN2A*** | Na+ Channel | Q99250 | NM_021007.3 | 6 | 51 | GoF, LoF, Mixed LoF/GoF | Infantile (1–12 mo), Neonatal (<1 mo) | KRE-005, KRE-006, KRE-007, KRE-151, KRE-152, KRE-218 |
| 10 | ***SCN1A*** | Na+ Channel | P35498 | NM_001165963.4 | 7 | 47 | GoF, Haploinsuff., LoF, Mixed LoF/GoF | Early Child. (1–5 yr), Infantile (1–12 mo) | KRE-001, KRE-002, KRE-003, KRE-004, KRE-149, KRE-150, KRE-217 |
| 11 | ***SCN8A*** | Na+ Channel | Q9UQD0 | NM_014191.4 | 5 | 46 | GoF | Infantile (1–12 mo) | KRE-008, KRE-009, KRE-153, KRE-154, KRE-219 |
| 12 | ***STXBP1*** | Synaptic & Cytoskeleton | P61764 | NM_003165.6 | 5 | 46 | Dom.-Neg., LoF | Infantile (1–12 mo), Neonatal (<1 mo) | KRE-038, KRE-039, KRE-177, KRE-178, KRE-245 |
| 13 | ***PMM2*** | Mito., Metabolic & PME | O15305 | NM_000303.3 | 1 | 43 | LoF | Early Child. (1–5 yr) | KRE-261 |
| 14 | ***KCNT1*** | K+ & HCN Channel | Q5JUK3 | NM_020822.3 | 5 | 40 | GoF | Child./Adol. (>5 yr), Infantile (1–12 mo), Neonatal (<1 mo) | KRE-014, KRE-015, KRE-157, KRE-158, KRE-221 |
| 15 | ***PPT1*** | Mito., Metabolic & PME | P50897 | NM_000310.4 | 1 | 40 | LoF | Infantile (1–12 mo) | KRE-263 |
| 16 | ***GABRG2*** | Ligand-Gated Channel | P18507 | NM_000816.4 | 2 | 38 | Dom.-Neg., LoF | Early Child. (1–5 yr), Infantile (1–12 mo) | KRE-023, KRE-226 |
| 17 | ***EPM2A*** | Mito., Metabolic & PME | O95278 | NM_005670.4 | 2 | 37 | LoF | Child./Adol. (>5 yr) | KRE-084, KRE-274 |
| 18 | ***KCNQ2*** | K+ & HCN Channel | O43526 | NM_172107.4 | 6 | 36 | Dom.-Neg., GoF, LoF | Neonatal (<1 mo) | KRE-010, KRE-011, KRE-012, KRE-155, KRE-156, KRE-220 |
| 19 | ***PCDH19*** | Synaptic & Cytoskeleton | Q8TAB3 | NM_001184880.2 | 3 | 36 | LoF | Infantile (1–12 mo) | KRE-043, KRE-201, KRE-249 |
| 20 | ***GNAO1*** | Synaptic & Cytoskeleton | P09471 | NM_020988.3 | 3 | 34 | GoF, Mixed LoF/GoF | Infantile (1–12 mo), Neonatal (<1 mo) | KRE-044, KRE-181, KRE-248 |
| 21 | ***ARX*** | Chromatin & NDD | Q96QS3 | NM_139058.3 | 1 | 33 | LoF | Infantile (1–12 mo) | KRE-089 |
| 22 | ***MTOR*** | mTOR & GATOR1 | P42345 | NM_004958.4 | 2 | 32 | GoF | Early Child. (1–5 yr) | KRE-048, KRE-297 |
| 23 | ***TPP1*** | Mito., Metabolic & PME | O14773 | NM_000391.4 | 1 | 32 | LoF | Early Child. (1–5 yr) | KRE-116 |
| 24 | ***TSC1*** | mTOR & GATOR1 | Q92574 | NM_000368.5 | 2 | 31 | Haploinsuff., LoF | Infantile (1–12 mo) | KRE-078, KRE-298 |
| 25 | ***CLN5*** | Mito., Metabolic & PME | O75503 | NM_006493.4 | 1 | 30 | LoF | Early Child. (1–5 yr) | KRE-264 |
| 26 | ***SCN1B*** | Na+ Channel | Q07699 | NM_001037.5 | 1 | 27 | LoF | Early Child. (1–5 yr) | KRE-053 |
| 27 | ***NHLRC1*** | Mito., Metabolic & PME | Q6VVB1 | NM_198586.3 | 2 | 22 | LoF | Child./Adol. (>5 yr) | KRE-115, KRE-275 |
| 28 | ***CLN8*** | Mito., Metabolic & PME | Q9UBY8 | NM_018941.4 | 1 | 22 | LoF | Child./Adol. (>5 yr) | KRE-265 |
| 29 | ***CHRNA4*** | Ligand-Gated Channel | P43681 | NM_000744.7 | 1 | 21 | GoF | Child./Adol. (>5 yr) | KRE-030 |
| 30 | ***CDKL5*** | Chromatin & NDD | O76039 | NM_003159.3 | 4 | 20 | LoF | Infantile (1–12 mo) | KRE-049, KRE-050, KRE-179, KRE-247 |
| 31 | ***SLC19A3*** | Pumps & Transporters | Q9BZV2 | NM_025243.4 | 1 | 18 | LoF | Early Child. (1–5 yr) | KRE-161 |
| 32 | ***SLC2A1*** | Pumps & Transporters | P11166 | NM_006516.4 | 4 | 17 | Haploinsuff., LoF | Infantile (1–12 mo) | KRE-035, KRE-036, KRE-202, KRE-271 |
| 33 | ***CACNA1C*** | Ca2+ Channel | Q13936 | NM_199460.4 | 1 | 17 | GoF | Infantile (1–12 mo) | KRE-214 |
| 34 | ***NEU1*** | Mito., Metabolic & PME | Q99519 | NM_000434.4 | 1 | 17 | LoF | Child./Adol. (>5 yr) | KRE-266 |
| 35 | ***PIGV*** | Mito., Metabolic & PME | Q9NUD9 | NM_017837.4 | 1 | 17 | LoF | Infantile (1–12 mo) | KRE-257 |
| 36 | ***HNRNPH2*** | Chromatin & NDD | P55795 | NM_019597.4 | 1 | 16 | GoF | Early Child. (1–5 yr) | KRE-284 |
| 37 | ***KCNC1*** | K+ & HCN Channel | P48547 | NM_001112741.2 | 1 | 16 | Dom.-Neg. | Child./Adol. (>5 yr) | KRE-056 |
| 38 | ***TRPM3*** | Ligand-Gated Channel | Q9HCF6 | NM_001366145.2 | 1 | 16 | GoF | Early Child. (1–5 yr) | KRE-205 |
| 39 | ***ADNP*** | Chromatin & NDD | Q9H2P0 | NM_015339.5 | 1 | 15 | Haploinsuff. | Early Child. (1–5 yr) | KRE-200 |
| 40 | ***ALG1*** | Mito., Metabolic & PME | Q9BT22 | NM_019109.5 | 1 | 15 | LoF | Infantile (1–12 mo) | KRE-262 |
| 41 | ***PPP2R5D*** | Chromatin & NDD | Q14738 | NM_006245.4 | 1 | 15 | Dom.-Neg. | Early Child. (1–5 yr) | KRE-288 |
| 42 | ***PRRT2*** | Synaptic & Cytoskeleton | Q7Z6L0 | NM_145239.3 | 1 | 15 | Haploinsuff. | Infantile (1–12 mo) | KRE-041 |
| 43 | ***MFSD8*** | Mito., Metabolic & PME | Q8NHS3 | NM_152778.4 | 1 | 14 | LoF | Early Child. (1–5 yr) | KRE-168 |
| 44 | ***KCNA2*** | K+ & HCN Channel | P16389 | NM_004974.4 | 3 | 13 | Dom.-Neg., GoF | Infantile (1–12 mo) | KRE-016, KRE-017, KRE-222 |
| 45 | ***SLC6A1*** | Pumps & Transporters | P30531 | NM_003042.4 | 3 | 13 | LoF | Early Child. (1–5 yr) | KRE-037, KRE-160, KRE-228 |
| 46 | ***CLN6*** | Mito., Metabolic & PME | Q9NWW5 | NM_017882.3 | 1 | 13 | LoF | Early Child. (1–5 yr) | KRE-167 |
| 47 | ***KCNMA1*** | K+ & HCN Channel | Q12791 | NM_002247.4 | 1 | 13 | GoF | Early Child. (1–5 yr) | KRE-057 |
| 48 | ***PIK3R2*** | mTOR & GATOR1 | O00459 | NM_005027.4 | 1 | 13 | GoF | Early Child. (1–5 yr) | KRE-176 |
| 49 | ***DEPDC5*** | mTOR & GATOR1 | O75140 | NM_001242896.3 | 3 | 12 | Haploinsuff. | Variable | KRE-045, KRE-182, KRE-296 |
| 50 | ***AMT*** | Mito., Metabolic & PME | P48728 | NM_000481.4 | 1 | 12 | LoF | Neonatal (<1 mo) | KRE-253 |
| 51 | ***ATP1A2*** | Pumps & Transporters | P50993 | NM_000702.4 | 1 | 12 | LoF | Child./Adol. (>5 yr) | KRE-064 |
| 52 | ***GABRA1*** | Ligand-Gated Channel | P14867 | NM_000806.6 | 2 | 11 | LoF | Child./Adol. (>5 yr), Infantile (1–12 mo) | KRE-022, KRE-225 |
| 53 | ***TBC1D24*** | Synaptic & Cytoskeleton | Q9ULP9 | NM_001199107.2 | 2 | 11 | LoF | Infantile (1–12 mo) | KRE-103, KRE-300 |
| 54 | ***TUBA1A*** | Synaptic & Cytoskeleton | Q71U36 | NM_006009.4 | 2 | 11 | Dom.-Neg., LoF | Infantile (1–12 mo) | KRE-129, KRE-251 |
| 55 | ***DHDDS*** | Synaptic & Cytoskeleton | Q86SQ9 | NM_024887.4 | 1 | 11 | Dom.-Neg. | Early Child. (1–5 yr) | KRE-233 |
| 56 | ***PNPO*** | Mito., Metabolic & PME | Q9NVS9 | NM_018129.4 | 2 | 10 | LoF | Neonatal (<1 mo) | KRE-083, KRE-273 |
| 57 | ***BTD*** | Mito., Metabolic & PME | P43251 | NM_000060.4 | 1 | 10 | LoF | Infantile (1–12 mo) | KRE-172 |
| 58 | ***CHRNA2*** | Ligand-Gated Channel | Q15822 | NM_000742.4 | 1 | 10 | GoF | Child./Adol. (>5 yr) | KRE-100 |
| 59 | ***GAMT*** | Mito., Metabolic & PME | Q14353 | NM_000156.6 | 1 | 10 | LoF | Early Child. (1–5 yr) | KRE-124 |
| 60 | ***GLDC*** | Mito., Metabolic & PME | P23378 | NM_000170.3 | 1 | 10 | LoF | Neonatal (<1 mo) | KRE-170 |
| 61 | ***SYN1*** | Synaptic & Cytoskeleton | P17600 | NM_006950.3 | 1 | 10 | LoF | Variable | KRE-101 |
| 62 | ***CACNA1E*** | Ca2+ Channel | Q15878 | NM_001205293.3 | 1 | 9 | GoF | Infantile (1–12 mo) | KRE-058 |
| 63 | ***CNTNAP2*** | Synaptic & Cytoskeleton | Q9UHC6 | NM_014141.6 | 1 | 9 | LoF | Early Child. (1–5 yr) | KRE-104 |
| 64 | ***CUX2*** | Chromatin & NDD | O14529 | NM_015267.4 | 1 | 9 | GoF | Early Child. (1–5 yr) | KRE-291 |
| 65 | ***ZEB2*** | Chromatin & NDD | O60315 | NM_014795.4 | 1 | 9 | Haploinsuff. | Early Child. (1–5 yr) | KRE-195 |
| 66 | ***DNM1*** | Synaptic & Cytoskeleton | Q05193 | NM_004408.4 | 2 | 8 | Dom.-Neg. | Infantile (1–12 mo) | KRE-042, KRE-203 |
| 67 | ***CHRNB2*** | Ligand-Gated Channel | P17787 | NM_000748.3 | 1 | 8 | GoF | Child./Adol. (>5 yr) | KRE-061 |
| 68 | ***CSNK2A1*** | Chromatin & NDD | P68400 | NM_001895.4 | 1 | 8 | Mixed LoF/GoF | Early Child. (1–5 yr) | KRE-290 |
| 69 | ***TBCK*** | mTOR & GATOR1 | Q8TEA7 | NM_001163435.2 | 1 | 8 | LoF | Early Child. (1–5 yr) | KRE-175 |
| 70 | ***CACNA1A*** | Ca2+ Channel | O00555 | NM_001127221.2 | 3 | 7 | GoF | Early Child. (1–5 yr), Infantile (1–12 mo), Neonatal (<1 mo) | KRE-020, KRE-021, KRE-224 |
| 71 | ***WWOX*** | Chromatin & NDD | Q9NZC7 | NM_016373.4 | 2 | 7 | LoF | Infantile (1–12 mo) | KRE-090, KRE-204 |
| 72 | ***SLC6A8*** | Pumps & Transporters | P48029 | NM_005629.4 | 1 | 7 | LoF | Early Child. (1–5 yr) | KRE-212 |
| 73 | ***DCX*** | Synaptic & Cytoskeleton | O43602 | NM_000555.4 | 2 | 6 | LoF | Early Child. (1–5 yr), Variable | KRE-127, KRE-252 |
| 74 | ***FOXG1*** | Chromatin & NDD | P55316 | NM_005249.5 | 2 | 6 | Haploinsuff. | Infantile (1–12 mo) | KRE-088, KRE-250 |
| 75 | ***GRIN1*** | Ligand-Gated Channel | Q05586 | NM_007327.4 | 2 | 6 | Dom.-Neg., LoF | Infantile (1–12 mo) | KRE-059, KRE-060 |
| 76 | ***GRIN2A*** | Ligand-Gated Channel | Q12879 | NM_000833.5 | 4 | 5 | Dom.-Neg., GoF | Early Child. (1–5 yr), Infantile (1–12 mo) | KRE-026, KRE-027, KRE-028, KRE-159 |
| 77 | ***SLC1A2*** | Pumps & Transporters | P43004 | NM_004171.4 | 3 | 5 | Dom.-Neg., Mixed LoF/GoF | Infantile (1–12 mo), Neonatal (<1 mo) | KRE-031, KRE-032, KRE-033 |
| 78 | ***SYNGAP1*** | Synaptic & Cytoskeleton | Q96PV0 | NM_006772.3 | 3 | 5 | Haploinsuff. | Early Child. (1–5 yr) | KRE-040, KRE-180, KRE-246 |
| 79 | ***PIK3CA*** | mTOR & GATOR1 | P42336 | NM_006218.4 | 2 | 5 | GoF | Neonatal (<1 mo) | KRE-079, KRE-080 |
| 80 | ***CREBBP*** | Chromatin & NDD | Q92793 | NM_004380.3 | 1 | 5 | GoF | Variable | KRE-281 |
| 81 | ***FGF13*** | Synaptic & Cytoskeleton | Q92913 | NM_004114.5 | 1 | 5 | GoF | Infantile (1–12 mo) | KRE-244 |
| 82 | ***GOSR2*** | Mito., Metabolic & PME | O14653 | NM_004287.4 | 1 | 5 | LoF | Child./Adol. (>5 yr) | KRE-117 |
| 83 | ***HUWE1*** | Chromatin & NDD | Q7Z6Z7 | NM_031407.6 | 1 | 5 | LoF | Early Child. (1–5 yr) | KRE-285 |
| 84 | ***KCNA1*** | K+ & HCN Channel | Q09470 | NM_000217.3 | 1 | 5 | Dom.-Neg. | Early Child. (1–5 yr) | KRE-139 |
| 85 | ***RHOBTB2*** | Synaptic & Cytoskeleton | Q9BYZ6 | NM_015178.4 | 1 | 5 | GoF | Infantile (1–12 mo) | KRE-108 |
| 86 | ***SYT1*** | Synaptic & Cytoskeleton | P21579 | NM_005639.3 | 1 | 5 | Dom.-Neg. | Infantile (1–12 mo) | KRE-229 |
| 87 | ***KCNB1*** | K+ & HCN Channel | Q14721 | NM_004975.4 | 3 | 4 | Dom.-Neg., LoF | Early Child. (1–5 yr), Infantile (1–12 mo) | KRE-054, KRE-055, KRE-223 |
| 88 | ***NPRL2*** | mTOR & GATOR1 | Q8WTW4 | NM_006545.5 | 2 | 4 | Haploinsuff., LoF | Child./Adol. (>5 yr), Variable | KRE-075, KRE-076 |
| 89 | ***SLC13A5*** | Pumps & Transporters | Q86YT5 | NM_177550.5 | 2 | 4 | LoF | Neonatal (<1 mo) | KRE-065, KRE-066 |
| 90 | ***SYNJ1*** | Synaptic & Cytoskeleton | O43426 | NM_003895.4 | 2 | 4 | LoF | Child./Adol. (>5 yr), Neonatal (<1 mo) | KRE-073, KRE-074 |
| 91 | ***ADGRG1*** | Synaptic & Cytoskeleton | Q9Y653 | NM_005682.7 | 1 | 4 | LoF | Early Child. (1–5 yr) | KRE-239 |
| 92 | ***AP2M1*** | Synaptic & Cytoskeleton | Q96CW1 | NM_004068.4 | 1 | 4 | LoF | Early Child. (1–5 yr) | KRE-232 |
| 93 | ***CAD*** | Mito., Metabolic & PME | P27708 | NM_004341.5 | 1 | 4 | LoF | Early Child. (1–5 yr) | KRE-121 |
| 94 | ***CNKSR2*** | Synaptic & Cytoskeleton | Q8WXI2 | NM_014927.5 | 1 | 4 | LoF | Early Child. (1–5 yr) | KRE-196 |
| 95 | ***COL4A1*** | Synaptic & Cytoskeleton | P02462 | NM_001845.6 | 1 | 4 | Dom.-Neg. | Variable | KRE-240 |
| 96 | ***CSNK2B*** | Chromatin & NDD | P67870 | NM_001320.7 | 1 | 4 | LoF | Infantile (1–12 mo) | KRE-289 |
| 97 | ***IQSEC2*** | Synaptic & Cytoskeleton | Q5JU85 | NM_001111125.3 | 1 | 4 | LoF | Variable | KRE-105 |
| 98 | ***KCNJ10*** | K+ & HCN Channel | P78508 | NM_002241.5 | 1 | 4 | LoF | Infantile (1–12 mo) | KRE-092 |
| 99 | ***KDM5C*** | Chromatin & NDD | P41229 | NM_004187.5 | 1 | 4 | LoF | Variable | KRE-279 |
| 100 | ***KIF5C*** | Synaptic & Cytoskeleton | O60282 | NM_004522.3 | 1 | 4 | Dom.-Neg. | Infantile (1–12 mo) | KRE-236 |
| 101 | ***NECAP1*** | Synaptic & Cytoskeleton | Q8NC96 | NM_015509.4 | 1 | 4 | LoF | Infantile (1–12 mo) | KRE-184 |
| 102 | ***NTRK2*** | Chromatin & NDD | Q16620 | NM_006180.6 | 1 | 4 | GoF | Infantile (1–12 mo) | KRE-138 |
| 103 | ***PIGT*** | Mito., Metabolic & PME | Q969N2 | NM_015937.5 | 1 | 4 | LoF | Infantile (1–12 mo) | KRE-165 |
| 104 | ***PURA*** | Chromatin & NDD | Q00577 | NM_005859.5 | 1 | 4 | LoF | Early Child. (1–5 yr) | KRE-132 |
| 105 | ***SLC25A22*** | Pumps & Transporters | Q9H936 | NM_024698.6 | 1 | 4 | LoF | Neonatal (<1 mo) | KRE-067 |
| 106 | ***WDR45*** | Mito., Metabolic & PME | Q9Y484 | NM_007075.3 | 1 | 4 | LoF | Infantile (1–12 mo) | KRE-287 |
| 107 | ***CHD2*** | Chromatin & NDD | O14647 | NM_001271.4 | 2 | 3 | Haploinsuff. | Early Child. (1–5 yr) | KRE-130, KRE-295 |
| 108 | ***GRIN2B*** | Ligand-Gated Channel | Q13224 | NM_000834.5 | 2 | 3 | GoF | Child./Adol. (>5 yr), Infantile (1–12 mo) | KRE-029, KRE-227 |
| 109 | ***HCN1*** | K+ & HCN Channel | O60741 | NM_021072.4 | 2 | 3 | GoF | Infantile (1–12 mo) | KRE-018, KRE-019 |
| 110 | ***AARS1*** | Mito., Metabolic & PME | P49588 | NM_001605.3 | 1 | 3 | LoF | Infantile (1–12 mo) | KRE-269 |
| 111 | ***ATP6V0C*** | Pumps & Transporters | P27449 | NM_001694.4 | 1 | 3 | LoF | Infantile (1–12 mo) | KRE-213 |
| 112 | ***CACNA1B*** | Ca2+ Channel | Q00975 | NM_000718.4 | 1 | 3 | LoF | Infantile (1–12 mo) | KRE-143 |
| 113 | ***CACNA1G*** | Ca2+ Channel | O43497 | NM_018896.5 | 1 | 3 | GoF | Early Child. (1–5 yr) | KRE-095 |
| 114 | ***CLCN6*** | Pumps & Transporters | P51797 | NM_001286.4 | 1 | 3 | GoF | Infantile (1–12 mo) | KRE-207 |
| 115 | ***DDX3X*** | Chromatin & NDD | O00571 | NM_001356.5 | 1 | 3 | Dom.-Neg. | Early Child. (1–5 yr) | KRE-283 |
| 116 | ***DYNC1H1*** | Synaptic & Cytoskeleton | Q14204 | NM_001376.5 | 1 | 3 | Dom.-Neg. | Infantile (1–12 mo) | KRE-235 |
| 117 | ***FLNA*** | Synaptic & Cytoskeleton | P21333 | NM_001456.4 | 1 | 3 | LoF | Child./Adol. (>5 yr) | KRE-128 |
| 118 | ***GABRD*** | Ligand-Gated Channel | O14764 | NM_000815.5 | 1 | 3 | GoF | Early Child. (1–5 yr) | KRE-146 |
| 119 | ***GRIA1*** | Ligand-Gated Channel | P42261 | NM_000827.4 | 1 | 3 | GoF | Early Child. (1–5 yr) | KRE-210 |
| 120 | ***KCNH1*** | K+ & HCN Channel | O95259 | NM_172362.3 | 1 | 3 | GoF | Early Child. (1–5 yr) | KRE-094 |
| 121 | ***KCNQ3*** | K+ & HCN Channel | O43525 | NM_004519.4 | 1 | 3 | GoF | Early Child. (1–5 yr) | KRE-013 |
| 122 | ***KCTD7*** | Mito., Metabolic & PME | Q96MP8 | NM_153033.4 | 1 | 3 | LoF | Early Child. (1–5 yr) | KRE-169 |
| 123 | ***LGI1*** | Synaptic & Cytoskeleton | O95970 | NM_005097.4 | 1 | 3 | LoF | Child./Adol. (>5 yr) | KRE-051 |
| 124 | ***MDH2*** | Mito., Metabolic & PME | P40926 | NM_005918.4 | 1 | 3 | LoF | Infantile (1–12 mo) | KRE-267 |
| 125 | ***MOCS1*** | Mito., Metabolic & PME | Q9NZB8 | NM_005943.5 | 1 | 3 | LoF | Neonatal (<1 mo) | KRE-171 |
| 126 | ***PGAP3*** | Mito., Metabolic & PME | Q96FM1 | NM_033419.4 | 1 | 3 | LoF | Early Child. (1–5 yr) | KRE-260 |
| 127 | ***PRICKLE1*** | Mito., Metabolic & PME | Q96MT3 | NM_153026.4 | 1 | 3 | LoF | Child./Adol. (>5 yr) | KRE-119 |
| 128 | ***PTEN*** | mTOR & GATOR1 | P60484 | NM_000314.8 | 1 | 3 | LoF | Infantile (1–12 mo) | KRE-286 |
| 129 | ***SETBP1*** | Chromatin & NDD | Q9Y6X0 | NM_015559.3 | 1 | 3 | GoF | Infantile (1–12 mo) | KRE-198 |
| 130 | ***SMARCA2*** | Chromatin & NDD | P51531 | NM_003070.5 | 1 | 3 | Dom.-Neg. | Early Child. (1–5 yr) | KRE-280 |
| 131 | ***SPATA5*** | Mito., Metabolic & PME | Q8NB90 | NM_145207.3 | 1 | 3 | LoF | Infantile (1–12 mo) | KRE-292 |
| 132 | ***SUOX*** | Mito., Metabolic & PME | P51687 | NM_000456.3 | 1 | 3 | LoF | Neonatal (<1 mo) | KRE-254 |
| 133 | ***GABRB3*** | Ligand-Gated Channel | P28472 | NM_000814.6 | 2 | 2 | LoF | Infantile (1–12 mo) | KRE-024, KRE-025 |
| 134 | ***SNAP25*** | Synaptic & Cytoskeleton | P60880 | NM_130811.3 | 2 | 2 | Dom.-Neg. | Infantile (1–12 mo) | KRE-069, KRE-070 |
| 135 | ***SPTAN1*** | Synaptic & Cytoskeleton | Q13813 | NM_001130438.3 | 2 | 2 | Dom.-Neg. | Infantile (1–12 mo) | KRE-071, KRE-072 |
| 136 | ***ALG13*** | Mito., Metabolic & PME | Q9NP73 | NM_001099922.3 | 1 | 2 | LoF | Infantile (1–12 mo) | KRE-131 |
| 137 | ***BCKDK*** | Mito., Metabolic & PME | O14874 | NM_005881.4 | 1 | 2 | LoF | Early Child. (1–5 yr) | KRE-256 |
| 138 | ***CLCN4*** | Pumps & Transporters | P51793 | NM_001830.4 | 1 | 2 | LoF | Infantile (1–12 mo) | KRE-164 |
| 139 | ***CPLX1*** | Synaptic & Cytoskeleton | O14810 | NM_006651.4 | 1 | 2 | LoF | Infantile (1–12 mo) | KRE-231 |
| 140 | ***CYFIP2*** | Synaptic & Cytoskeleton | Q96F07 | NM_001037333.3 | 1 | 2 | GoF | Infantile (1–12 mo) | KRE-109 |
| 141 | ***DMXL2*** | Synaptic & Cytoskeleton | Q8TDJ6 | NM_015263.5 | 1 | 2 | LoF | Neonatal (<1 mo) | KRE-185 |
| 142 | ***EEF1A2*** | Synaptic & Cytoskeleton | Q05639 | NM_001958.5 | 1 | 2 | Dom.-Neg. | Infantile (1–12 mo) | KRE-111 |
| 143 | ***EHMT1*** | Chromatin & NDD | Q9H9B1 | NM_024757.5 | 1 | 2 | Haploinsuff. | Early Child. (1–5 yr) | KRE-282 |
| 144 | ***FGF12*** | Na+ Channel | P61328 | NM_021032.5 | 1 | 2 | GoF | Neonatal (<1 mo) | KRE-106 |
| 145 | ***FOLR1*** | Pumps & Transporters | P15328 | NM_016725.3 | 1 | 2 | LoF | Early Child. (1–5 yr) | KRE-122 |
| 146 | ***GRIN2D*** | Ligand-Gated Channel | O15399 | NM_000836.4 | 1 | 2 | GoF | Infantile (1–12 mo) | KRE-098 |
| 147 | ***KCND2*** | K+ & HCN Channel | Q9NZV8 | NM_012281.3 | 1 | 2 | GoF | Infantile (1–12 mo) | KRE-140 |
| 148 | ***KCNJ11*** | K+ & HCN Channel | Q14654 | NM_000525.4 | 1 | 2 | GoF | Infantile (1–12 mo) | KRE-208 |
| 149 | ***KCNK4*** | K+ & HCN Channel | Q9NYG8 | NM_033310.3 | 1 | 2 | GoF | Early Child. (1–5 yr) | KRE-216 |
| 150 | ***KIF1A*** | Synaptic & Cytoskeleton | Q12756 | NM_004321.8 | 1 | 2 | Dom.-Neg. | Infantile (1–12 mo) | KRE-190 |
| 151 | ***MOCS2*** | Mito., Metabolic & PME | O96007 | NM_004531.5 | 1 | 2 | LoF | Neonatal (<1 mo) | KRE-255 |
| 152 | ***NPRL3*** | mTOR & GATOR1 | Q12980 | NM_001077350.3 | 1 | 2 | Haploinsuff. | Variable | KRE-077 |
| 153 | ***PIGA*** | Mito., Metabolic & PME | P37287 | NM_002641.4 | 1 | 2 | LoF | Neonatal (<1 mo) | KRE-123 |
| 154 | ***PIGO*** | Mito., Metabolic & PME | Q8TEQ8 | NM_032634.4 | 1 | 2 | LoF | Infantile (1–12 mo) | KRE-258 |
| 155 | ***PLPBP*** | Mito., Metabolic & PME | O94903 | NM_007198.4 | 1 | 2 | LoF | Neonatal (<1 mo) | KRE-120 |
| 156 | ***RARS2*** | Mito., Metabolic & PME | Q5T160 | NM_020320.4 | 1 | 2 | LoF | Neonatal (<1 mo) | KRE-270 |
| 157 | ***SCARB2*** | Mito., Metabolic & PME | Q14108 | NM_005506.4 | 1 | 2 | LoF | Child./Adol. (>5 yr) | KRE-118 |
| 158 | ***SCN3A*** | Na+ Channel | Q9NY46 | NM_006922.4 | 1 | 2 | GoF | Neonatal (<1 mo) | KRE-091 |
| 159 | ***SETD1B*** | Chromatin & NDD | Q9UPS6 | NM_015048.4 | 1 | 2 | LoF | Early Child. (1–5 yr) | KRE-277 |
| 160 | ***SHANK3*** | Synaptic & Cytoskeleton | Q9BYB0 | NM_033517.3 | 1 | 2 | Haploinsuff. | Variable | KRE-197 |
| 161 | ***SLC12A5*** | Pumps & Transporters | Q9H2X9 | NM_020708.5 | 1 | 2 | LoF | Infantile (1–12 mo) | KRE-113 |
| 162 | ***TUBG1*** | Synaptic & Cytoskeleton | P23258 | NM_001070.5 | 1 | 2 | Dom.-Neg. | Infantile (1–12 mo) | KRE-238 |
| 163 | ***WDR62*** | Synaptic & Cytoskeleton | O43379 | NM_001083961.2 | 1 | 2 | LoF | Infantile (1–12 mo) | KRE-242 |
| 164 | ***YWHAG*** | Synaptic & Cytoskeleton | P61981 | NM_012479.4 | 1 | 2 | Dom.-Neg. | Infantile (1–12 mo) | KRE-110 |
| 165 | ***ABCC8*** | Pumps & Transporters | Q09428 | NM_000352.6 | 1 | 1 | GoF | Infantile (1–12 mo) | KRE-209 |
| 166 | ***ACTG1*** | Synaptic & Cytoskeleton | P63261 | NM_001614.5 | 1 | 1 | GoF | Early Child. (1–5 yr) | KRE-243 |
| 167 | ***AKT3*** | mTOR & GATOR1 | Q9Y243 | NM_005465.7 | 1 | 1 | GoF | Neonatal (<1 mo) | KRE-125 |
| 168 | ***ANKRD11*** | Chromatin & NDD | Q6UB99 | NM_013275.6 | 1 | 1 | Haploinsuff. | Early Child. (1–5 yr) | KRE-192 |
| 169 | ***AP3B2*** | Synaptic & Cytoskeleton | Q13367 | NM_004644.5 | 1 | 1 | LoF | Infantile (1–12 mo) | KRE-183 |
| 170 | ***ARHGEF9*** | Synaptic & Cytoskeleton | O43307 | NM_015185.4 | 1 | 1 | LoF | Neonatal (<1 mo) | KRE-186 |
| 171 | ***ARID1B*** | Chromatin & NDD | Q8NFD2 | NM_020732.3 | 1 | 1 | Haploinsuff. | Early Child. (1–5 yr) | KRE-193 |
| 172 | ***ATP1A1*** | Pumps & Transporters | P05023 | NM_000701.8 | 1 | 1 | Mixed LoF/GoF | Infantile (1–12 mo) | KRE-163 |
| 173 | ***ATP6V1A*** | Pumps & Transporters | P38606 | NM_001690.4 | 1 | 1 | LoF | Infantile (1–12 mo) | KRE-114 |
| 174 | ***CACNA1D*** | Ca2+ Channel | Q01668 | NM_000720.4 | 1 | 1 | GoF | Infantile (1–12 mo) | KRE-215 |
| 175 | ***CLN3*** | Mito., Metabolic & PME | Q13286 | NM_001042432.2 | 1 | 1 | LoF | Child./Adol. (>5 yr) | KRE-166 |
| 176 | ***GABBR2*** | Ligand-Gated Channel | O75899 | NM_005458.8 | 1 | 1 | LoF | Infantile (1–12 mo) | KRE-147 |
| 177 | ***GABRA2*** | Ligand-Gated Channel | P47869 | NM_000807.4 | 1 | 1 | LoF | Neonatal (<1 mo) | KRE-144 |
| 178 | ***GABRA5*** | Ligand-Gated Channel | P31644 | NM_000810.4 | 1 | 1 | Mixed LoF/GoF | Infantile (1–12 mo) | KRE-097 |
| 179 | ***GABRB1*** | Ligand-Gated Channel | P18505 | NM_000812.4 | 1 | 1 | Mixed LoF/GoF | Infantile (1–12 mo) | KRE-145 |
| 180 | ***GABRB2*** | Ligand-Gated Channel | P47870 | NM_021911.3 | 1 | 1 | Dom.-Neg. | Neonatal (<1 mo) | KRE-096 |
| 181 | ***GOT2*** | Mito., Metabolic & PME | P00505 | NM_002080.4 | 1 | 1 | LoF | Infantile (1–12 mo) | KRE-268 |
| 182 | ***GRIA2*** | Ligand-Gated Channel | P42262 | NM_000826.4 | 1 | 1 | GoF | Infantile (1–12 mo) | KRE-099 |
| 183 | ***GRIA3*** | Ligand-Gated Channel | P42263 | NM_000828.5 | 1 | 1 | LoF | Early Child. (1–5 yr) | KRE-191 |
| 184 | ***GRIA4*** | Ligand-Gated Channel | P48058 | NM_000829.4 | 1 | 1 | GoF | Early Child. (1–5 yr) | KRE-211 |
| 185 | ***HCN2*** | K+ & HCN Channel | Q9UL51 | NM_001194.4 | 1 | 1 | LoF | Child./Adol. (>5 yr) | KRE-148 |
| 186 | ***HNRNPU*** | Chromatin & NDD | Q00839 | NM_031844.3 | 1 | 1 | Haploinsuff. | Infantile (1–12 mo) | KRE-133 |
| 187 | ***KCNH5*** | K+ & HCN Channel | Q8NCM2 | NM_139318.5 | 1 | 1 | GoF | Infantile (1–12 mo) | KRE-141 |
| 188 | ***KCNQ5*** | K+ & HCN Channel | Q9NR82 | NM_019842.4 | 1 | 1 | GoF | Infantile (1–12 mo) | KRE-142 |
| 189 | ***KCNT2*** | K+ & HCN Channel | Q6UVM3 | NM_198503.5 | 1 | 1 | GoF | Infantile (1–12 mo) | KRE-093 |
| 190 | ***KMT2A*** | Chromatin & NDD | Q03164 | NM_001197104.2 | 1 | 1 | LoF | Variable | KRE-199 |
| 191 | ***KMT2D*** | Chromatin & NDD | O14686 | NM_003482.4 | 1 | 1 | Haploinsuff. | Child./Adol. (>5 yr) | KRE-278 |
| 192 | ***MEF2C*** | Chromatin & NDD | Q06413 | NM_002397.5 | 1 | 1 | Haploinsuff. | Infantile (1–12 mo) | KRE-194 |
| 193 | ***NALCN*** | Na+ Channel | Q8IZF0 | NM_052867.4 | 1 | 1 | GoF | Infantile (1–12 mo) | KRE-206 |
| 194 | ***NEXMIF*** | Chromatin & NDD | Q5QGS0 | NM_001008537.3 | 1 | 1 | LoF | Early Child. (1–5 yr) | KRE-137 |
| 195 | ***NUS1*** | Synaptic & Cytoskeleton | Q96E22 | NM_138459.5 | 1 | 1 | Haploinsuff. | Infantile (1–12 mo) | KRE-234 |
| 196 | ***OCLN*** | Synaptic & Cytoskeleton | Q16625 | NM_002538.4 | 1 | 1 | LoF | Neonatal (<1 mo) | KRE-241 |
| 197 | ***PAFAH1B1*** | Synaptic & Cytoskeleton | P43034 | NM_000430.4 | 1 | 1 | LoF | Infantile (1–12 mo) | KRE-187 |
| 198 | ***PIGW*** | Mito., Metabolic & PME | Q7Z7B1 | NM_178517.4 | 1 | 1 | LoF | Infantile (1–12 mo) | KRE-259 |
| 199 | ***PPP3CA*** | Synaptic & Cytoskeleton | Q08209 | NM_000944.5 | 1 | 1 | LoF | Infantile (1–12 mo) | KRE-107 |
| 200 | ***RELN*** | Synaptic & Cytoskeleton | P78509 | NM_005045.4 | 1 | 1 | LoF | Infantile (1–12 mo) | KRE-189 |
| 201 | ***RHEB*** | mTOR & GATOR1 | Q15382 | NM_005614.4 | 1 | 1 | GoF | Early Child. (1–5 yr) | KRE-126 |
| 202 | ***SLC1A3*** | Pumps & Transporters | P43003 | NM_004172.5 | 1 | 1 | Mixed LoF/GoF | Early Child. (1–5 yr) | KRE-034 |
| 203 | ***SLC25A12*** | Pumps & Transporters | O75746 | NM_003705.5 | 1 | 1 | LoF | Infantile (1–12 mo) | KRE-162 |
| 204 | ***SLC35A2*** | Pumps & Transporters | P78381 | NM_005660.3 | 1 | 1 | LoF | Infantile (1–12 mo) | KRE-068 |
| 205 | ***SMC1A*** | Chromatin & NDD | Q14683 | NM_006306.4 | 1 | 1 | Haploinsuff. | Infantile (1–12 mo) | KRE-134 |
| 206 | ***STRADA*** | mTOR & GATOR1 | Q7RTN6 | NM_001003787.4 | 1 | 1 | LoF | Infantile (1–12 mo) | KRE-174 |
| 207 | ***STX1B*** | Synaptic & Cytoskeleton | P61266 | NM_052874.5 | 1 | 1 | LoF | Early Child. (1–5 yr) | KRE-102 |
| 208 | ***SZT2*** | mTOR & GATOR1 | Q5T011 | NM_015284.4 | 1 | 1 | LoF | Infantile (1–12 mo) | KRE-112 |
| 209 | ***TCF4*** | Chromatin & NDD | P15884 | NM_001083962.2 | 1 | 1 | Dom.-Neg. | Variable | KRE-136 |
| 210 | ***TUBB2A*** | Synaptic & Cytoskeleton | Q13885 | NM_001069.3 | 1 | 1 | Dom.-Neg. | Infantile (1–12 mo) | KRE-237 |
| 211 | ***TUBB2B*** | Synaptic & Cytoskeleton | Q9BVA1 | NM_178012.5 | 1 | 1 | Dom.-Neg. | Infantile (1–12 mo) | KRE-188 |
| 212 | ***UBE3A*** | Chromatin & NDD | Q05086 | NM_130838.4 | 1 | 1 | LoF | Early Child. (1–5 yr) | KRE-135 |
| 213 | ***VAMP2*** | Synaptic & Cytoskeleton | P63027 | NM_014232.3 | 1 | 1 | Dom.-Neg. | Neonatal (<1 mo) | KRE-230 |

**Supplementary Table S3: Master Reference Bibliography of All 362 Unique PubMed-Verified Publications**

Complete PubMed-verified master bibliography of all 362 unique peer-reviewed publications (1992–2026) supporting KRE-001–KRE-300.

| **#** | **Year** | **PMID** | **DOI** | **Role** | **Full Peer-Reviewed Citation** | **Linked KRE IDs** |
| --- | --- | --- | --- | --- | --- | --- |
| 1 | 2026 | **41239557** | 10.1093/brain/awaf430 | Primary | Merkevicius K et al. Brain 149(7):2344–2362 (2026). | KRE-173 |
| 2 | 2024 | **38038360** | 10.1093/brain/awad403 | Secondary | Rinaldi B et al. Brain 147(5):1837–1855 (2024). | KRE-191 |
| 3 | 2024 | **38410936** | 10.1111/epi.17882 | Primary | Gallagher D et al. Epilepsia 65(4):1046–1059 (2024). | KRE-149 |
| 4 | 2023 | **36074901** | 10.1093/brain/awac330 | Primary | Mattison KA, Tossing G, Mulroe F, et al. ATP6V0C variants impair V-ATPase function causing a neurodevelopmental disorder often associated with epilepsy. Brain. 2023;146(4):1357-1372. | KRE-213 |
| 5 | 2023 | **36648066** | 10.7554/eLife.81032 | Secondary | Burglen L, Van Hoeymissen E, Qebibo L, et al. Gain-of-function variants in the ion channel gene TRPM3 underlie a spectrum of neurodevelopmental disorders. eLife. 2023;12:e81032. | KRE-205 |
| 6 | 2023 | **37142469** | 10.1016/j.parkreldis.2023.105405 | Primary | Novelli M et al. Parkinsonism & Related Disorders 111:105405 (2023). | KRE-181 |
| 7 | 2023 | **37278968** | 10.1007/s13311-023-01395-z | Secondary | Aledo-Serrano Á et al. Neurotherapeutics 20(5):1392–1400 (2023). | KRE-068 |
| 8 | 2023 | **37501613** | 10.1111/epi.17731 | Secondary | Lindquist BE et al. Epilepsia 64(10):e214–e221 (2023). | KRE-160 |
| 9 | 2023 | **37619436** | 10.1016/j.pediatrneurol.2023.06.015 | Secondary | Shelkowitz E, Singh P, Yang E, et al. Variants in PTEN are associated with a diverse spectrum of cortical dysplasia. Pediatr Neurol. 2023;147:154-162. | KRE-286 |
| 10 | 2022 | **34382076** | 10.1093/brain/awab299 | Primary | Galosi S, Edani BH, Martinelli S, et al. De novo DHDDS variants cause a neurodevelopmental and neurodegenerative disorder with myoclonus. Brain. 2022;145(1):208-223. | KRE-233 |
| 11 | 2022 | **34431999** | 10.1093/brain/awab321 | Primary & Sec. | Johannesen KM et al. Brain 145(9):2991–3009 (2022). | KRE-154, KRE-219 |
| 12 | 2022 | **34633442** | 10.1093/brain/awab391 | Primary | Ahring PK et al. Brain 145(4):1299–1309 (2022). | KRE-146 |
| 13 | 2022 | **34961934** | 10.1111/epi.17154 | Secondary | Kovermann P et al. Epilepsia 63(2):388–401 (2022). | KRE-031, KRE-033 |
| 14 | 2022 | **35101335** | 10.1016/j.gim.2021.12.002 | Secondary | Melland H, Bumbak F, Kolesnik-Taylor A, et al. Expanding the genotype and phenotype spectrum of SYT1-associated neurodevelopmental disorder. Genet Med. 2022;24(4):880-893. | KRE-229 |
| 15 | 2022 | **35190816** | 10.1093/brain/awab327 | Primary | Xian J et al. Brain 145(5):1668–1683 (2022). | KRE-177, KRE-178, KRE-245 |
| 16 | 2022 | **35675825** | 10.1016/j.ajhg.2022.05.009 | Primary | Ismail V, Zachariassen LG, Godwin A, et al. Identification and functional evaluation of GRIA1 missense and truncation variants in individuals with ID: An emerging neurodevelopmental syndrome. Am J Hum Genet. 2022;109(7):1217-1241. | KRE-210 |
| 17 | 2022 | **36161652** | 10.1111/epi.17419 | Primary | Coombs ID et al. Epilepsia 63(12):e156–e163 (2022). | KRE-099 |
| 18 | 2021 | **33047306** | 10.1111/cge.13862 | Primary | MacKay CI, Wong K, Demarest ST, et al. Exploring genotype-phenotype relationships in the CDKL5 deficiency disorder using an international dataset. Clin Genet. 2021;99(1):157-165. | KRE-247 |
| 19 | 2021 | **33190975** | 10.1016/j.braindev.2020.10.016 | Secondary | Ittiwut C, Boonkrongsak R, Kuptanon C, et al. Novel de novo mutation substantiates ATP6V0C as a gene causing epilepsy with intellectual disability. Brain Dev. 2021;43(3):490-494. | KRE-213 |
| 20 | 2021 | **33245860** | 10.1016/j.ajhg.2020.10.017 | Primary | Fry AE, Marra C, Derrick AV, et al. Missense variants in the N-terminal domain of the A isoform of FHF2/FGF13 cause an X-linked developmental and epileptic encephalopathy. Am J Hum Genet. 2021;108(1):176-185. | KRE-244 |
| 21 | 2021 | **33299146** | 10.1038/s41436-020-01020-w | Primary | Klöckner C et al. Genetics in Medicine 23(4):653–660 (2021). | KRE-070 |
| 22 | 2021 | **33728377** | 10.1212/NXG.0000000000000551 | Secondary | Bain JM, Thornburg O, Pan C, et al. Detailed clinical and psychological phenotype of the X-linked HNRNPH2-related neurodevelopmental disorder. Neurol Genet. 2021;7(1):e551. | KRE-284 |
| 23 | 2021 | **34032352** | 10.1002/ajmg.a.62350 | Primary | Poole RL, Curry PDK, Marcinkute R, et al. Delineating the Smith-Kingsmore syndrome phenotype: investigation of 16 patients with the MTOR c.5395G>A p.(Glu1799Lys) missense variant. Am J Med Genet A. 2021;185(8):2445-2454. | KRE-297 |
| 24 | 2021 | **34041744** | 10.1111/epi.16931 | Primary | Ernst ME, Baugh EH, Thomas A, et al. CSNK2B: a broad spectrum of neurodevelopmental disability and epilepsy severity. Epilepsia. 2021;62(7):e103-e109. | KRE-289 |
| 25 | 2021 | **34052562** | 10.1016/j.ejpn.2021.05.010 | Secondary | Le Roux M, Barth M, Gueden S, et al. CACNA1A-associated epilepsy: Electroclinical findings and treatment response on seizures in 18 patients. Eur J Paediatr Neurol. 2021;33:75-85. | KRE-224 |
| 26 | 2021 | **34114611** | 10.1093/brain/awab219 | Secondary | Bonardi CM et al. Brain 144(12):3635–3650 (2021). | KRE-157, KRE-158, KRE-221 |
| 27 | 2021 | **34211152** | 10.1016/j.xhgg.2021.100026 | Secondary | Boyle L et al. HGG Advances 2(2):100026 (2021). | KRE-190 |
| 28 | 2021 | **34345025** | 10.1038/s41436-021-01246-2 | Secondary | Weerts MJA, Lanko K, Guzmán-Vega FJ, et al. Delineating the molecular and phenotypic spectrum of the SETD1B-related syndrome. Genet Med. 2021;23(11):2122-2137. | KRE-277 |
| 29 | 2021 | **34470890** | 10.1126/scitranslmed.aaz4957 | Secondary | Hedrich UBS et al. Science Translational Medicine 13(609):eaaz4957 (2021). | KRE-016 |
| 30 | 2021 | **34889504** | 10.1002/ccr3.4882 | Primary | Balza C et al. Clinical Case Reports 9(12):e04882 (2021). | KRE-189 |
| 31 | 2020 | **32074998** | 10.3390/ijms21041286 | Secondary | Biswas D, Cary W, Nolta JA. PPP2R5D-related intellectual disability and neurodevelopmental delay: a review of the current understanding of the genetics and biochemical basis of the disorder. Int J Mol Sci. 2020;21(4):1286. | KRE-288 |
| 32 | 2020 | **32135084** | 10.1016/j.neuron.2020.01.042 | Secondary | Lennox AL, Hoye ML, Jiang R, et al. Pathogenic DDX3X mutations impair RNA metabolism and neurogenesis during fetal cortical development. Neuron. 2020;106(3):404-420.e8. | KRE-283 |
| 33 | 2020 | **32279304** | 10.1111/cge.13755 | Secondary | Carmignac V, Nambot S, Lehalle D, et al. Further delineation of the female phenotype with KDM5C disease causing variants: 19 new individuals and review of the literature. Clin Genet. 2020;98(1):43-55. | KRE-279 |
| 34 | 2020 | **32485575** | 10.1016/j.eplepsyres.2020.106371 | Secondary | Araki K, Nakamura R, Ito D, et al. NUS1 mutation in a family with epilepsy, cerebellar ataxia, and tremor. Epilepsy Res. 2020;164:106371. | KRE-234 |
| 35 | 2020 | **32588440** | 10.1002/ana.25809 | Secondary | Zaman T et al. Annals of Neurology 88(2):348–362 (2020). | KRE-091 |
| 36 | 2020 | **32656949** | 10.1002/ajmg.a.61729 | Secondary | Amabile S, Jeffries L, McGrath JM, et al. DYNC1H1-related disorders: A description of four new unrelated patients and a comprehensive review of previously reported variants. Am J Med Genet A. 2020;182(9):2049-2057. | KRE-235 |
| 37 | 2020 | **32820308** | 10.1038/s41436-020-0933-z | Primary | Rymen D et al. Genetics in Medicine 22(10):1589–1597 (2020). | KRE-121 |
| 38 | 2020 | **33217316** | 10.1016/j.ajhg.2020.11.004 | Primary | Polovitskaya MM, Barbini C, Martinelli D, et al. A recurrent gain-of-function mutation in CLCN6, encoding the ClC-6 Cl-/H+-exchanger, causes early-onset neurodegeneration. Am J Hum Genet. 2020;107(6):1062-1077. | KRE-207 |
| 39 | 2020 | **33241211** | 10.1093/braincomms/fcaa170 | Primary & Sec. | Goodspeed K et al. Brain Communications 2(2):fcaa170 (2020). | KRE-160, KRE-228 |
| 40 | 2019 | **29724491** | 10.1016/j.biopsych.2018.02.1173 | Secondary | Van Dijck A et al. Biological Psychiatry 85(4):287–297 (2019). | KRE-200 |
| 41 | 2019 | **29892053** | 10.1038/s41380-018-0066-9 | Secondary | Kolc KL et al. Molecular Psychiatry 24(6):869–881 (2019). | KRE-201, KRE-249 |
| 42 | 2019 | **30043187** | 10.1002/jimd.12045 | Primary | Coughlin CR 2nd, Swanson MA, Spector E, et al. The genotypic spectrum of ALDH7A1 mutations resulting in pyridoxine dependent epilepsy: A common epileptic encephalopathy. J Inherit Metab Dis. 2019;42(2):353-361. | KRE-272 |
| 43 | 2019 | **30093711** | 10.1038/s41436-018-0060-2 | Primary & Sec. | Baldassari S et al. Genetics in Medicine 21(2):398–408 (2019). | KRE-182, KRE-296 |
| 44 | 2019 | **30356143** | 10.1038/s41436-018-0339-3 | Secondary | Piard J et al. Genetics in Medicine 21(6):1308–1318 (2019). | KRE-090 |
| 45 | 2019 | **30541864** | 10.1212/WNL.0000000000006729 | Primary & Sec. | Vlaskamp DRM et al. Neurology 92(2):e96–e107 (2019). | KRE-040, KRE-180, KRE-246 |
| 46 | 2019 | **30544257** | 10.1093/brain/awy304 | Secondary | Strehlow V et al. Brain 142(1):80–92 (2019). | KRE-159 |
| 47 | 2019 | **30655572** | 10.1038/s10038-018-0559-z | Secondary | Nakashima M, Tohyama J, Nakagawa E, et al. Identification of de novo CSNK2A1 and CSNK2B variants in cases of global developmental delay with seizures. J Hum Genet. 2019;64(4):313-322. | KRE-290 |
| 48 | 2019 | **30682224** | 10.1111/epi.14653 | Primary | Kelly M, Park M, Mihalek I, et al. Spectrum of neurodevelopmental disease associated with the GNAO1 guanosine triphosphate-binding region. Epilepsia. 2019;60(3):406-418. | KRE-248 |
| 49 | 2019 | **30744660** | 10.1186/s13023-019-1020-x | Primary | Hebebrand M, Hüffmeier U, Trollmann R, et al. The mutational and phenotypic spectrum of TUBA1A-associated tubulinopathy. Orphanet J Rare Dis. 2019;14(1):38. | KRE-251 |
| 50 | 2019 | **30779207** | 10.1002/ana.25438 | Secondary | Berecki G et al. Annals of Neurology 85(4):514–525 (2019). | KRE-004 |
| 51 | 2019 | **30892814** | 10.1002/ajmg.a.61131 | Primary | Banka S, Sayer R, Breen C, et al. Genotype-phenotype specificity in Menke-Hennekam syndrome caused by missense variants in exon 30 or 31 of CREBBP. Am J Med Genet A. 2019;179(6):1058-1070. | KRE-281 |
| 52 | 2019 | **30928302** | 10.1016/j.pediatrneurol.2019.02.015 | Secondary | Olson HE et al. Pediatric Neurology 97:18–25 (2019). | KRE-179 |
| 53 | 2019 | **30929742** | 10.1016/j.ajhg.2019.02.016 | Primary | Salpietro V, Malintan NT, Llano-Rivas I, et al. Mutations in the Neuronal Vesicular SNARE VAMP2 Affect Synaptic Membrane Fusion and Impair Human Neurodevelopment. Am J Hum Genet. 2019;104(4):721-730. | KRE-230 |
| 54 | 2019 | **30937933** | 10.1002/ana.25477 | Secondary | Stergachis AB et al. Annals of Neurology 85(6):921–926 (2019). | KRE-032, KRE-033 |
| 55 | 2019 | **30982612** | 10.1016/j.ajhg.2019.03.005 | Primary | Gorman KM et al. American Journal of Human Genetics 104(5):948–956 (2019). | KRE-143 |
| 56 | 2019 | **31104773** | 10.1016/j.ajhg.2019.04.001 | Primary | Helbig I, Lopez-Hernandez T, Shor O, et al. A Recurrent Missense Variant in AP2M1 Impairs Clathrin-Mediated Endocytosis and Causes Developmental and Epileptic Encephalopathy. Am J Hum Genet. 2019;104(6):1060-1072. | KRE-232 |
| 57 | 2019 | **31187889** | 10.1002/ana.25522 | Primary | Sands TT et al. Annals of Neurology 86(2):181–192 (2019). | KRE-013 |
| 58 | 2019 | **31278385** | 10.1038/s41431-019-0462-x | Primary | Dyment DA, Terhal PA, Rustad CF, et al. De novo substitutions of TRPM3 cause intellectual disability and epilepsy. Eur J Hum Genet. 2019;27(10):1611-1618. | KRE-205 |
| 59 | 2019 | **31300643** | 10.1038/s41467-019-10910-w | Secondary | Salpietro V et al. Nature Communications 10(1):3094 (2019). | KRE-099 |
| 60 | 2019 | **31337748** | 10.1038/s12276-019-0277-4 | Primary | Zhao S et al. Experimental & Molecular Medicine 51(7):1–11 (2019). | KRE-126 |
| 61 | 2019 | **31422819** | 10.1016/j.ajhg.2019.07.015 | Primary | van Karnebeek CDM, Ramos RJ, Wen XY, et al. Bi-allelic GOT2 Mutations Cause a Treatable Malate-Aspartate Shuttle-Related Encephalopathy. Am J Hum Genet. 2019;105(3):534-548. | KRE-268 |
| 62 | 2019 | **31600826** | 10.1002/ana.25607 | Secondary | Kang SK, Vanoye CG, Misra SN, et al. Spectrum of Kv2.1 dysfunction in KCNB1-associated neurodevelopmental disorders. Ann Neurol. 2019;86(6):899-912. | KRE-223 |
| 63 | 2019 | **31688942** | 10.1093/brain/awz326 | Primary | Esposito A et al. Brain 142(12):3876–3891 (2019). | KRE-185 |
| 64 | 2018 | **27550844** | 10.1038/mp.2016.135 | Primary | Palmer EE et al. Molecular Psychiatry 23(2):222–230 (2018). | KRE-164 |
| 65 | 2018 | **29150892** | 10.1136/jmedgenet-2017-104946 | Secondary | Reijnders MRF et al. Journal of Medical Genetics 55(2):104–113 (2018). | KRE-132 |
| 66 | 2018 | **29180823** | 10.1038/s41431-017-0038-6 | Secondary | Moortgat S, Berland S, Aukrust I, et al. HUWE1 variants cause dominant X-linked intellectual disability: a clinical study of 21 patients. Eur J Hum Genet. 2018;26(1):64-74. | KRE-285 |
| 67 | 2018 | **29196579** | 10.1212/WNL.0000000000004762 | Primary | McTague A, Nair U, Malhotra S, et al. Clinical and molecular characterization of KCNT1-related severe early-onset epilepsy. Neurology. 2018;90(1):e55-e66. | KRE-221 |
| 68 | 2018 | **29276004** | 10.1016/j.ajhg.2017.11.008 | Primary | Straub J et al. American Journal of Human Genetics 102(1):44–57 (2018). | KRE-108 |
| 69 | 2018 | **29283439** | 10.1002/ana.25130 | Secondary | Ortiz-González XR et al. Annals of Neurology 83(1):153–165 (2018). | KRE-175 |
| 70 | 2018 | **29300389** | 10.1038/gim.2017.221 | Primary | Ivanovski I et al. Genetics in Medicine 20(9):965–975 (2018). | KRE-195 |
| 71 | 2018 | **29315614** | 10.1111/epi.13986 | Primary | Johannesen KM, Gardella E, Linnankivi T, et al. Defining the phenotypic spectrum of SLC6A1 mutations. Epilepsia. 2018;59(2):389-402. | KRE-228 |
| 72 | 2018 | **29322246** | 10.1007/s00439-017-1863-y | Primary | Hiraide T, Nakashima M, Yamoto K, et al. De novo variants in SETD1B are associated with intellectual disability, epilepsy and autism. Hum Genet. 2018;137(1):95-104. | KRE-277 |
| 73 | 2018 | **29466837** | 10.1002/ana.25188 | Primary | Zaman T et al. Annals of Neurology 83(4):703–717 (2018). | KRE-091 |
| 74 | 2018 | **29507423** | 10.1038/s41588-018-0067-2 | Primary | Ishiura H, Doi K, Mitsui J, et al. Expansions of intronic TTTCA and TTTTA repeats in benign adult familial myoclonic epilepsy. Nat Genet. 2018;50(4):581-590. | KRE-293 |
| 75 | 2018 | **29534297** | 10.1002/ana.25208 | Primary | Nakashima M et al. Annals of Neurology 83(4):794–806 (2018). | KRE-109 |
| 76 | 2018 | **29574747** | 10.1111/cge.13254 | Primary | Baer S et al. Clinical Genetics 94(1):141–152 (2018). | KRE-199 |
| 77 | 2018 | **29630738** | 10.1002/ana.25222 | Primary | Chatron N, Møller RS, Champaigne NL, et al. The epilepsy phenotypic spectrum associated with a recurrent CUX2 variant. Ann Neurol. 2018;83(5):926-934. | KRE-291 |
| 78 | 2018 | **29668857** | 10.1093/brain/awy092 | Primary | Fassio A et al. Brain 141(6):1703–1718 (2018). | KRE-114 |
| 79 | 2018 | **29719671** | 10.1186/s13229-018-0205-9 | Primary | De Rubeis S et al. Molecular Autism 9:31 (2018). | KRE-197 |
| 80 | 2018 | **29740868** | 10.1002/ana.25248 | Primary | Ambrosino P et al. Annals of Neurology 83(5):1041–1047 (2018). | KRE-093 |
| 81 | 2018 | **29878067** | 10.1093/brain/awy145 | Primary | Chemin J et al. Brain 141(7):1998–2013 (2018). | KRE-095 |
| 82 | 2018 | **29961870** | 10.1093/brain/awy171 | Primary | Butler KM et al. Brain 141(8):2392–2405 (2018). | KRE-097, KRE-144 |
| 83 | 2018 | **30107533** | 10.1093/brain/awy209 | Primary | Baker K, Gordon SL, Melland H, et al. SYT1-associated neurodevelopmental disorder: a case series. Brain. 2018;141(9):2576-2591. | KRE-229 |
| 84 | 2018 | **30167850** | 10.1007/s00439-018-1929-5 | Secondary | Bramswig NC, Bertoli-Avella AM, Albrecht B, et al. Genetic variants in components of the NALCN-UNC80-UNC79 ion channel complex cause a broad clinical phenotype (NALCN channelopathies). Hum Genet. 2018;137(9):753-768. | KRE-206 |
| 85 | 2018 | **30290154** | 10.1016/j.ajhg.2018.09.001 | Primary | Bauer CK, Calligari P, Radio FC, et al. Mutations in KCNK4 that affect gating cause a recognizable neurodevelopmental syndrome. Am J Hum Genet. 2018;103(4):621-630. | KRE-216 |
| 86 | 2018 | **30343943** | 10.1016/j.ajhg.2018.09.006 | Primary | Helbig KL et al. Am J Hum Genet 103(5):666–678 (2018). | KRE-058 |
| 87 | 2018 | **30388404** | 10.1016/j.ajhg.2018.10.004 | Primary | Schlingmann KP et al. American Journal of Human Genetics 103(5):808–816 (2018). | KRE-163 |
| 88 | 2018 | **30413645** | 10.1212/WNL.0000000000006567 | Secondary | Zagaglia S, Selch C, Nisevic JR, et al. Neurologic phenotypes associated with COL4A1/2 mutations: Expanding the spectrum of disease. Neurology. 2018;91(22):e2078-e2088. | KRE-240 |
| 89 | 2018 | **30533527** | 10.1212/NXG.0000000000000281 | Primary | Vegas N, Cavallin M, Maillard C, et al. Delineating FOXG1 syndrome: From congenital microcephaly to hyperkinetic encephalopathy. Neurol Genet. 2018;4(6):e281. | KRE-250 |
| 90 | 2018 | **30584598** | 10.1212/NXG.0000000000000294 | Primary | Sim NS et al. Neurology: Genetics 4(6):e294 (2018). | KRE-068 |
| 91 | 2017 | **27362913** | 10.1038/gim.2016.74 | Secondary | Coughlin CR II et al. Genetics in Medicine 19(1):104–111 (2017). | KRE-170, KRE-253 |
| 92 | 2017 | **27568816** | 10.1111/cge.12854 | Secondary | Webster R et al. Clinical Genetics 91(5):756–763 (2017). | KRE-137 |
| 93 | 2017 | **27789573** | 10.1136/jmedgenet-2016-104083 | Primary | Ishii A et al. Journal of Medical Genetics 54(3):202–211 (2017). | KRE-096 |
| 94 | 2017 | **27989324** | 10.1016/j.ajhg.2016.11.014 | Primary | Ait-El-Mkadem S, Dayem-Quere M, Gusic M, et al. Mutations in MDH2, Encoding a Krebs Cycle Enzyme, Cause Early-Onset Severe Encephalopathy. Am J Hum Genet. 2017;100(1):151-159. | KRE-267 |
| 95 | 2017 | **28007989** | 10.1093/brain/aww300 | Secondary | Koch J et al. Brain 140(2):279–286 (2017). | KRE-121 |
| 96 | 2017 | **28098945** | 10.1111/epi.13666 | Primary | Damiano JA et al. Epilepsia 58(3):e40–e43 (2017). | KRE-196 |
| 97 | 2017 | **28099478** | 10.1371/journal.pgen.1006536 | Primary | Ogden KK et al. PLoS Genetics 13(1):e1006536 (2017). | KRE-028 |
| 98 | 2017 | **28139826** | 10.1111/epi.13677 | Primary | Mulkey SB et al. Epilepsia 58(3):436–445 (2017). | KRE-012, KRE-220 |
| 99 | 2017 | **28166369** | 10.1111/epi.13669 | Primary | Symonds JD et al. Epilepsia 58(4):565–575 (2017). | KRE-134 |
| 100 | 2017 | **28283832** | 10.1007/s00439-017-1772-0 | Primary | Depienne C et al. Human Genetics 136(4):463–479 (2017). | KRE-133 |
| 101 | 2017 | **28377535** | 10.1136/jmedgenet-2016-104509 | Secondary | Platzer K, Yuan H, Schütz H, et al. GRIN2B encephalopathy: novel findings on phenotype, variant clustering, functional consequences and treatment aspects. J Med Genet. 2017;54(7):460-470. | KRE-227 |
| 102 | 2017 | **28379373** | 10.1093/brain/awx054 | Primary & Sec. | Wolff M et al. Brain 140(5):1316–1336 (2017). | KRE-005, KRE-006, KRE-007, KRE-151, KRE-152, KRE-218 |
| 103 | 2017 | **28404210** | 10.1016/j.braindev.2017.03.025 | Primary | Kurahashi N, Miyake N, Mizuno S, et al. Characteristics of epilepsy in patients with Kabuki syndrome with KMT2D mutations. Brain Dev. 2017;39(8):672-677. | KRE-278 |
| 104 | 2017 | **28422131** | 10.1038/ejhg.2017.52 | Primary | Redler S, Strom TM, Wieland T, et al. Variants in CPLX1 in two families with autosomal-recessive severe infantile myoclonic epilepsy and ID. Eur J Hum Genet. 2017;25(7):889-893. | KRE-231 |
| 105 | 2017 | **28585349** | 10.1002/humu.23270 | Secondary | Poirier K, Hubert L, Viot G, et al. CSNK2B splice site mutations in patients cause intellectual disability with or without myoclonic epilepsy. Hum Mutat. 2017;38(8):932-941. | KRE-289 |
| 106 | 2017 | **28589176** | 10.1212/NXG.0000000000000148 | Secondary | Alber M et al. Neurology: Genetics 3(3):e148 (2017). | KRE-186 |
| 107 | 2017 | **28628100** | 10.1038/nn.4589 | Secondary | Geisheker MR, Heymann G, Wang T, et al. Hotspots of missense mutation identify novel neurodevelopmental disorder genes and functional domains. Nat Neurosci. 2017;20(8):1043-1051. | KRE-210 |
| 108 | 2017 | **28669405** | 10.1016/j.ajhg.2017.05.016 | Primary | Lehman A et al. American Journal of Human Genetics 101(1):65–74 (2017). | KRE-142 |
| 109 | 2017 | **28679690** | 10.1212/WNL.0000000000004152 | Primary | von Spiczak S et al. Neurology 89(4):385–394 (2017). | KRE-203 |
| 110 | 2017 | **28747448** | 10.1212/WNL.0000000000004262 | Secondary | Feng H, Sjögren B, Karaj B, Shaw V, Gezer A, Neubig RR. Movement disorder in GNAO1 encephalopathy associated with gain-of-function mutations. Neurology. 2017;89(8):762-770. | KRE-248 |
| 111 | 2017 | **28777935** | 10.1016/j.ajhg.2017.07.004 | Primary | Guella I et al. American Journal of Human Genetics 101(2):300–310 (2017). | KRE-110 |
| 112 | 2017 | **28794285** | 10.1212/WNL.0000000000004331 | Primary | Sadleir LG et al. Neurology 89(10):1035–1042 (2017). | KRE-004 |
| 113 | 2017 | **28806457** | 10.1001/jamaneurol.2017.1714 | Primary | de Kovel CGF, Syrbe S, Brilstra EH, et al. Neurodevelopmental disorders caused by de novo variants in KCNB1 genotypes and phenotypes. JAMA Neurol. 2017;74(10):1228-1236. | KRE-223 |
| 114 | 2017 | **28856709** | 10.1002/ana.25032 | Primary | Yoo Y et al. Annals of Neurology 82(3):466–478 (2017). | KRE-147 |
| 115 | 2017 | **28942967** | 10.1016/j.ajhg.2017.08.013 | Primary | Myers CT et al. American Journal of Human Genetics 101(4):516–524 (2017). | KRE-107 |
| 116 | 2017 | **29048727** | 10.1002/ajmg.a.38496 | Primary | Michels S, Foss K, Park K, et al. Mutations of KIF5C cause a neurodevelopmental disorder of infantile-onset epilepsy, absent language, and distinctive malformations of cortical development. Am J Med Genet A. 2017;173(12):3127-3131. | KRE-236 |
| 117 | 2017 | **29050392** | 10.1093/brain/awx184 | Secondary | Masnada S, Hedrich UBS, Gardella E, et al. Clinical spectrum and genotype-phenotype associations of KCNA2-related encephalopathies. Brain. 2017;140(9):2337-2354. | KRE-222 |
| 118 | 2017 | **29100083** | 10.1016/j.ajhg.2017.09.008 | Primary & Sec. | Hamdan FF et al. American Journal of Human Genetics 101(5):664–685 (2017). | KRE-138, KRE-233, KRE-234 |
| 119 | 2017 | **29220673** | 10.1016/j.ajhg.2017.11.004 | Primary | Martin S, Chamberlin A, Shinde DN, et al. De novo variants in GRIA4 lead to intellectual disability with or without seizures and gait abnormalities. Am J Hum Genet. 2017;101(6):1013-1020. | KRE-211 |
| 120 | 2016 | **25966631** | 10.1038/ejhg.2015.92 | Secondary | Saitsu H et al. European Journal of Human Genetics 24(1):129–134 (2016). | KRE-181 |
| 121 | 2016 | **26505888** | 10.1002/ana.24547 | Primary | Ricos MG et al. Annals of Neurology 79(1):120–131 (2016). | KRE-075, KRE-076, KRE-077 |
| 122 | 2016 | **26865518** | 10.1212/WNL.0000000000002457 | Secondary | Stamberger H et al. Neurology 86(10):954–962 (2016). | KRE-177 |
| 123 | 2016 | **26900580** | 10.1002/acn3.276 | Primary | Wagnon JL et al. Annals of Clinical and Translational Neurology 3(2):114–123 (2016). | KRE-153, KRE-219 |
| 124 | 2016 | **26914553** | 10.1111/epi.13344 | Secondary | Kodera H, Ohba C, Kato M, et al. De novo GABRA1 mutations in Ohtahara and West syndromes. Epilepsia. 2016;57(4):566-573. | KRE-225 |
| 125 | 2016 | **26931382** | 10.1002/humu.22983 | Primary | Ng BG, Shiryaev SA, Rymen D, et al. ALG1-CDG: Clinical and Molecular Characterization of 39 Unreported Patients. Hum Mutat. 2016;37(7):653-660. | KRE-262 |
| 126 | 2016 | **26950270** | 10.1002/ana.24631 | Primary | Janve VS et al. Annals of Neurology 79(5):806–825 (2016). | KRE-145 |
| 127 | 2016 | **27040691** | 10.1016/j.ajhg.2016.03.016 | Primary | Bhoj EJ et al. American Journal of Human Genetics 98(4):782–788 (2016). | KRE-175 |
| 128 | 2016 | **27048600** | 10.1007/s00439-016-1661-y | Primary | Okur V, Cho MT, Henderson L, et al. De novo mutations in CSNK2A1 are associated with neurodevelopmental abnormalities and dysmorphic features. Hum Genet. 2016;135(7):699-705. | KRE-290 |
| 129 | 2016 | **27130160** | 10.1136/bmjopen-2015-009537 | Primary | Friez MJ, Brooks SS, Stevenson RE, et al. HUWE1 mutations in Juberg-Marsidi and Brooks syndromes: the results of an X-chromosome exome sequencing study. BMJ Open. 2016;6(4):e009537. | KRE-285 |
| 130 | 2016 | **27164704** | 10.1212/WNL.0000000000002740 | Primary | Lemke JR et al. Neurology 86(23):2171–2178 (2016). | KRE-059, KRE-060 |
| 131 | 2016 | **27164707** | 10.1212/WNL.0000000000002752 | Primary | Siekierska A et al. Neurology 86(23):2162–2170 (2016). | KRE-106 |
| 132 | 2016 | **27170158** | 10.1002/ajmg.a.37727 | Primary | Bi W et al. American Journal of Medical Genetics Part A 170A(8):2181–2185 (2016). | KRE-174 |
| 133 | 2016 | **27357416** | 10.1136/jmedgenet-2016-103909 | Primary | de Lange IM et al. Journal of Medical Genetics 53(12):850–858 (2016). | KRE-137 |
| 134 | 2016 | **27476654** | 10.1016/j.ajhg.2016.06.003 | Primary | Epi4K Consortium. Am J Hum Genet 99(2):287–298 (2016). | KRE-020, KRE-031, KRE-032, KRE-224 |
| 135 | 2016 | **27521439** | 10.1212/WNL.0000000000003087 | Primary | Johannesen K, Marini C, Pfeffer S, et al. Phenotypic spectrum of GABRA1: From generalized epilepsies to severe epileptic encephalopathies. Neurology. 2016;87(11):1140-1151. | KRE-225 |
| 136 | 2016 | **27545675** | 10.1016/j.ajhg.2016.06.028 | Primary | Bain JM, Cho MT, Telegrafi A, et al. Variants in HNRNPH2 on the X chromosome are associated with a neurodevelopmental disorder in females. Am J Hum Genet. 2016;99(3):728-734. | KRE-284 |
| 137 | 2016 | **27591244** | 10.1093/brain/aww180 | Primary | Hardies K et al. Brain 139(9):2420–2430 (2016). | KRE-073 |
| 138 | 2016 | **27602407** | 10.1212/NXG.0000000000000096 | Primary | Millichap JJ et al. Neurology: Genetics 2(5):e96 (2016). | KRE-155 |
| 139 | 2016 | **27616483** | 10.1016/j.ajhg.2016.07.013 | Primary | Li D et al. American Journal of Human Genetics 99(4):802–816 (2016). | KRE-098 |
| 140 | 2016 | **27830187** | 10.1212/NXG.0000000000000118 | Secondary | Møller RS, Weckhuysen S, Chipaux M, et al. Germline and somatic mutations in the MTOR gene in focal cortical dysplasia and epilepsy. Neurol Genet. 2016;2(6):e118. | KRE-297 |
| 141 | 2016 | **27889060** | 10.1016/j.ajhg.2016.10.009 | Primary | Assoum M et al. Am J Hum Genet 99(6):1368–1376 (2016). | KRE-183 |
| 142 | 2016 | **27912044** | 10.1016/j.ajhg.2016.10.011 | Primary | Darin N et al. American Journal of Human Genetics 99(6):1325–1337 (2016). | KRE-120 |
| 143 | 2015 | **24697219** | 10.1111/cge.12394 | Primary | Nakajima J et al. Clinical Genetics 87(4):356–361 (2015). | KRE-111 |
| 144 | 2015 | **25401298** | 10.1038/ng.3144 | Primary | Muona M et al. Nature Genetics 47(1):39–46 (2015). | KRE-056 |
| 145 | 2015 | **25411427** | 10.1136/jmedgenet-2014-102748 | Primary | Mignot C et al. Journal of Medical Genetics 52(1):61–70 (2015). | KRE-090 |
| 146 | 2015 | **25420144** | 10.1038/ng.3153 | Primary | Simons C et al. Nature Genetics 47(1):73–77 (2015). | KRE-094 |
| 147 | 2015 | **25568300** | 10.1212/WNL.0000000000001211 | Primary & Sec. | Larsen J et al. Neurology 84(5):480–489 (2015). | KRE-009, KRE-153 |
| 148 | 2015 | **25623524** | 10.1002/ana.24368 | Primary | Baulac S, Ishida S, Marsan E, et al. Familial focal epilepsy with focal cortical dysplasia due to DEPDC5 mutations. Ann Neurol. 2015;77(4):675-683. | KRE-296 |
| 149 | 2015 | **25657822** | 10.1186/1866-1955-7-2 | Primary | Fehr S et al. Journal of Neurodevelopmental Disorders 7:2 (2015). | KRE-179 |
| 150 | 2015 | **25672921** | 10.1212/WNL.0000000000001305 | Secondary | Thomas RH et al. Neurology 84(9):951–958 (2015). | KRE-130 |
| 151 | 2015 | **25683120** | 10.1016/j.ajhg.2015.01.003 | Primary | Chong JX, McMillin MJ, Shively KM, et al. De novo mutations in NALCN cause a syndrome characterized by congenital contractures of the limbs and face, hypotonia, and developmental delay. Am J Hum Genet. 2015;96(3):462-473. | KRE-206 |
| 152 | 2015 | **25740515** | 10.1523/JNEUROSCI.4423-14.2015 | Secondary | Miceli F et al. J Neurosci 35(9):3782–3793 (2015). | KRE-012 |
| 153 | 2015 | **25740938** | 10.1523/JNEUROSCI.4423-14.2015 | Secondary | Miceli F, Soldovieri MV, Ambrosino P, et al. Early-onset epileptic encephalopathy caused by gain-of-function mutations in the voltage sensor of Kv7.2 and Kv7.3 potassium channel subunits. J Neurosci. 2015;35(9):3782-3793. | KRE-220 |
| 154 | 2015 | **25751627** | 10.1038/ng.3239 | Primary | Syrbe S et al. Nature Genetics 47(4):393–399 (2015). | KRE-016, KRE-017, KRE-222 |
| 155 | 2015 | **25754450** | 10.1002/humu.22782 | Secondary | Meng H, Xu HQ, Yu L, et al. The SCN1A mutation database: updating information and analysis of the relationships among genotype, functional alteration, and phenotype. Hum Mutat. 2015;36(6):573-580. | KRE-217 |
| 156 | 2015 | **25783594** | 10.1093/brain/awv052 | Secondary | Galizia EC, Myers CT, Leu C, et al. CHD2 variants are a risk factor for photosensitivity in epilepsy. Brain. 2015;138(Pt 5):1198-1207. | KRE-295 |
| 157 | 2015 | **25799227** | 10.1038/nm.3824 | Primary | Lim JS et al. Nature Medicine 21(4):395–400 (2015). | KRE-048 |
| 158 | 2015 | **25817015** | 10.1016/j.ajhg.2015.02.012 | Primary | Simons C, Griffin LB, Helman G, et al. Loss-of-Function Alanyl-tRNA Synthetase Mutations Cause an Autosomal-Recessive Early-Onset Epileptic Encephalopathy with Persistent Myelination Defect. Am J Hum Genet. 2015;96(4):675-681. | KRE-269 |
| 159 | 2015 | **25865495** | 10.1016/j.ajhg.2015.02.016 | Primary | Carvill GL et al. Am J Hum Genet 96(5):808–815 (2015). | KRE-037 |
| 160 | 2015 | **26007637** | 10.1016/j.nbd.2015.04.017 | Primary | Abidi A et al. Neurobiology of Disease 80:80–92 (2015). | KRE-156 |
| 161 | 2015 | **26125038** | 10.1002/acn3.198 | Primary | Esmaeeli Nieh S et al. Ann Clin Transl Neurol 2(6):623–635 (2015). | KRE-190 |
| 162 | 2015 | **26168268** | 10.1172/JCI79860 | Primary | Houge G, Haesen D, Vissers LELM, et al. B56δ-related protein phosphatase 2A dysfunction identified in patients with intellectual disability. J Clin Invest. 2015;125(8):3051-3062. | KRE-288 |
| 163 | 2015 | **26235985** | 10.1016/j.ajhg.2015.07.004 | Primary | Snijders Blok L, Madsen E, Juusola J, et al. Mutations in DDX3X are a common cause of unexplained intellectual disability with gender-specific effects on Wnt signaling. Am J Hum Genet. 2015;97(2):343-352. | KRE-283 |
| 164 | 2015 | **26299366** | 10.1016/j.ajhg.2015.07.014 | Primary | Tanaka AJ, Cho MT, Millan F, et al. Mutations in SPATA5 are associated with microcephaly, intellectual disability, seizures, and hearing loss. Am J Hum Genet. 2015;97(3):457-464. | KRE-292 |
| 165 | 2015 | **26333769** | 10.1038/ncomms9038 | Primary | Stödberg T et al. Nature Communications 6:8038 (2015). | KRE-113 |
| 166 | 2015 | **26401995** | 10.1111/epi.13193 | Secondary | Dahlin M et al. Epilepsia 56(11):e176–e181 (2015). | KRE-162 |
| 167 | 2015 | **26539890** | 10.1016/j.neuron.2015.09.048 | Secondary | Karaca E, Harel T, Pehlivan D, et al. Genes that Affect Brain Structure and Function Identified by Rare Variant Analyses of Mendelian Neurologic Disease. Neuron. 2015;88(3):499-513. | KRE-231 |
| 168 | 2014 | **24268530** | 10.1016/j.ymgme.2013.10.018 | Secondary | Stockler-Ipsiroglu S et al. Molecular Genetics and Metabolism 111(1):16–25 (2014). | KRE-124 |
| 169 | 2014 | **24272827** | 10.1002/ana.24073 | Primary | Lemke JR et al. Annals of Neurology 75(1):147–154 (2014). | KRE-029 |
| 170 | 2014 | **24291220** | 10.1016/S1474-4422(13)70265-5 | Primary | Campeau PM, Kasperaviciute D, Lu JT, et al. The genetic basis of DOORS syndrome: an exome-sequencing study. Lancet Neurol. 2014;13(1):44-58. | KRE-300 |
| 171 | 2014 | **24339402** | 10.1002/ana.24073 | Primary | Lemke JR, Hendrickx R, Geider K, et al. GRIN2B mutations in West syndrome and intellectual disability with focal epilepsy. Ann Neurol. 2014;75(1):147-154. | KRE-227 |
| 172 | 2014 | **24367057** | 10.1136/jmedgenet-2013-102156 | Primary | Chiyonobu T, Inoue N, Morimoto M, Kinoshita T, Murakami Y. Glycosylphosphatidylinositol (GPI) anchor deficiency caused by mutations in PIGW is associated with West syndrome and hyperphosphatasia with mental retardation syndrome. J Med Genet. 2014;51(3):203-207. | KRE-259 |
| 173 | 2014 | **24369382** | 10.1093/brain/awt338 | Primary | Mallaret M et al. Brain 137(Pt 2):411–419 (2014). | KRE-204 |
| 174 | 2014 | **24399845** | 10.1136/jmedgenet-2013-102113 | Primary | Cuddapah VA, Pillai RB, Shekar KV, et al. Methyl-CpG-binding protein 2 (MECP2) mutation type is associated with disease severity in Rett syndrome. J Med Genet. 2014;51(3):152-158. | KRE-294 |
| 175 | 2014 | **24399846** | 10.1136/jmedgenet-2013-102030 | Primary | Alazami AM et al. J Med Genet 51(4):224–228 (2014). | KRE-184 |
| 176 | 2014 | **24439297** | 10.1016/j.ajhg.2013.12.012 | Primary | Howard MF, Murakami Y, Pagnamenta AT, et al. Mutations in PGAP3 impair GPI-anchor maturation, causing a subtype of hyperphosphatasia with mental retardation. Am J Hum Genet. 2014;94(2):278-287. | KRE-260 |
| 177 | 2014 | **24501278** | 10.1093/hmg/ddu056 | Primary | Lee H et al. Human Molecular Genetics 23(13):3481–3489 (2014). | KRE-140 |
| 178 | 2014 | **24531329** | 10.1038/ng.2899 | Primary | Helsmoortel C et al. Nature Genetics 46(4):380–384 (2014). | KRE-200 |
| 179 | 2014 | **24645144** | 10.1093/brain/awu051 | Primary | Mills PB, Camuzeaux SS, Footitt EJ, et al. Epilepsy due to PNPO mutations: genotype, environment and treatment affect presentation and outcome. Brain. 2014;137(Pt 5):1350-1360. | KRE-273 |
| 180 | 2014 | **24702957** | 10.1016/j.ajhg.2014.03.009 | Primary | Cushion TD, Paciorkowski AR, Pilz DT, et al. De novo mutations in the beta-tubulin gene TUBB2A cause simplified gyral patterning and infantile-onset epilepsy. Am J Hum Genet. 2014;94(4):634-641. | KRE-237 |
| 181 | 2014 | **24747641** | 10.1038/ng.2952 | Primary | Nava C et al. Nature Genetics 46(6):640–645 (2014). | KRE-018, KRE-019 |
| 182 | 2014 | **24763138** | 10.1002/acn3.39 | Primary | Pierson TM et al. Ann Clin Transl Neurol 1(3):190–198 (2014). | KRE-027 |
| 183 | 2014 | **24860126** | 10.1093/brain/awu082 | Secondary | Bahi-Buisson N, Poirier K, Fourniol F, et al. The wide spectrum of tubulinopathies: what are the key features for the diagnosis? Brain. 2014;137(Pt 6):1676-1700. | KRE-251 |
| 184 | 2014 | **24954899** | 10.1016/j.ajhg.2014.06.006 | Primary | Thévenon J et al. Am J Hum Genet 95(1):113–120 (2014). | KRE-065, KRE-066 |
| 185 | 2014 | **25042079** | 10.1002/ana.24229 | Secondary | Bearden D et al. Annals of Neurology 76(3):457–461 (2014). | KRE-014 |
| 186 | 2014 | **25169058** | 10.1002/ajmg.c.31409 | Secondary | Sousa SB, Hennekam RC; Nicolaides-Baraitser Syndrome International Consortium. Phenotype and genotype in Nicolaides-Baraitser syndrome. Am J Med Genet C Semin Med Genet. 2014;166C(3):302-314. | KRE-280 |
| 187 | 2014 | **25251459** | 10.1002/ana.24263 | Primary | Torkamani A et al. Annals of Neurology 76(4):529–540 (2014). | KRE-054, KRE-055 |
| 188 | 2014 | **25262651** | 10.1016/j.ajhg.2014.08.013 | Primary | EuroEPINOMICS-RES / Epi4K Consortia. Am J Hum Genet 95(4):360–370 (2014). | KRE-042 |
| 189 | 2014 | **25342064** | 10.1136/jmedgenet-2014-102798 | Primary | Hunt D et al. Journal of Medical Genetics 51(12):806–813 (2014). | KRE-132 |
| 190 | 2014 | **25362483** | 10.1038/ng.3130 | Primary | Schubert J et al. Nature Genetics 46(12):1327–1332 (2014). | KRE-102 |
| 191 | 2014 | **25524056** | 10.1111/epi.12806 | Primary | Ferlazzo E, Canafoglia L, Michelucci R, et al. Mild Lafora disease: clinical, neurophysiologic, and genetic findings. Epilepsia. 2014;55(12):e129-e133. | KRE-275 |
| 192 | 2013 | **22569581** | 10.1007/s10545-012-9487-9 | Primary | Cassandrini D, Cilio MR, Bianchi M, et al. Pontocerebellar hypoplasia type 6 caused by mutations in RARS2: definition of the clinical spectrum and molecular findings in five patients. J Inherit Metab Dis. 2013;36(1):43-53. | KRE-270 |
| 193 | 2013 | **22871751** | 10.1038/ejhg.2012.156 | Primary | Fehr S et al. Eur J Hum Genet 21(3):266–273 (2013). | KRE-050 |
| 194 | 2013 | **22903760** | 10.1002/humu.22202 | Primary | Hoogeveen-Westerveld M et al. Human Mutation 34(1):167–175 (2013). | KRE-046 |
| 195 | 2013 | **23365099** | 10.1093/brain/aws323 | Primary | Bahi-Buisson N, Souville I, Fourniol FJ, et al. New insights into genotype-phenotype correlations for the doublecortin-related lissencephaly spectrum. Brain. 2013;136(Pt 1):223-244. | KRE-252 |
| 196 | 2013 | **23435086** | 10.1038/ng.2562 | Secondary | Saitsu H, Nishimura T, Muramatsu K, et al. De novo mutations in the autophagy gene WDR45 cause static encephalopathy of childhood with neurodegeneration in adulthood. Nat Genet. 2013;45(4):445-449. | KRE-287 |
| 197 | 2013 | **23447547** | 10.1073/pnas.1216869110 | Secondary | Miceli F et al. PNAS 110(11):4386–4391 (2013). | KRE-010, KRE-011 |
| 198 | 2013 | **23542697** | 10.1038/ng.2599 | Primary & Sec. | Dibbens LM et al. Nature Genetics 45(5):546–551 (2013). | KRE-045, KRE-182 |
| 199 | 2013 | **23603762** | 10.1038/ng.2613 | Primary & Sec. | Poirier K, Lebrun N, Broix L, et al. Mutations in TUBG1, DYNC1H1, KIF5C and KIF2A cause malformations of cortical development and microcephaly. Nat Genet. 2013;45(6):639-647. | KRE-235, KRE-236, KRE-238 |
| 200 | 2013 | **23616120** | 10.1126/scitranslmed.3005271 | Secondary | Parker WE et al. Science Translational Medicine 5(182):182ra53 (2013). | KRE-174 |
| 201 | 2013 | **23636107** | 10.1136/jmedgenet-2013-101654 | Primary | Kvarnung M et al. Journal of Medical Genetics 50(8):521–528 (2013). | KRE-165 |
| 202 | 2013 | **23644449** | 10.1136/jmedgenet-2013-101658 | Primary | van de Kamp JM, Betsalel OT, Mercimek-Mahmutoglu S, et al. Phenotype and genotype in 101 males with X-linked creatine transporter deficiency. J Med Genet. 2013;50(7):463-472. | KRE-212 |
| 203 | 2013 | **23647072** | 10.1111/epi.12201 | Primary & Sec. | Veeramah KR et al. Epilepsia 54(7):1270–1281 (2013). | KRE-141, KRE-164 |
| 204 | 2013 | **23687123** | 10.1093/brain/awt095 | Primary | Hayflick SJ, Kruer MC, Gregory A, et al. β-Propeller protein-associated neurodegeneration: a new X-linked dominant disorder with brain iron accumulation. Brain. 2013;136(Pt 6):1708-1717. | KRE-287 |
| 205 | 2013 | **23708187** | 10.1038/ng.2646 | Primary | Carvill GL et al. Nature Genetics 45(7):825–830 (2013). | KRE-130, KRE-295 |
| 206 | 2013 | **23742248** | 10.1186/1750-1172-8-83 | Secondary | Alfadhel M et al. Orphanet Journal of Rare Diseases 8:83 (2013). | KRE-161 |
| 207 | 2013 | **23804563** | 10.1002/humu.22372 | Primary | Krebs CE et al. Human Mutation 34(9):1200–1207 (2013). | KRE-074 |
| 208 | 2013 | **23913001** | 10.1038/ng.2695 | Primary | Scholl UI, Goh G, Stölting G, et al. Somatic and germline CACNA1D calcium channel mutations in aldosterone-producing adenomas and primary aldosteronism. Nat Genet. 2013;45(9):1050-1054. | KRE-215 |
| 209 | 2013 | **23932106** | 10.1016/j.ajhg.2013.07.005 | Primary | Basel-Vanagaite L et al. American Journal of Human Genetics 93(3):548–555 (2013). | KRE-112 |
| 210 | 2013 | **23933819** | 10.1038/ng.2728 | Secondary | Lemke JR et al. Nature Genetics 45(9):1067–1072 (2013). | KRE-028 |
| 211 | 2013 | **23933820** | 10.1038/ng.2726 | Primary | Lesca G et al. Nature Genetics 45(9):1061–1066 (2013). | KRE-159 |
| 212 | 2013 | **23934111** | 10.1038/nature12439 | Primary & Sec. | Allen AS et al. (Epi4K Consortium). Nature 501(7466):217–221 (2013). | KRE-024, KRE-025, KRE-131, KRE-145 |
| 213 | 2013 | **23993192** | 10.1016/j.ajhg.2013.07.014 | Primary | Nakamura K et al. Am J Hum Genet 93(3):496–505 (2013). | KRE-044 |
| 214 | 2013 | **24029078** | 10.1016/j.gene.2013.08.096 | Primary | Ishii A et al. Gene 531(2):467–471 (2013). | KRE-157 |
| 215 | 2013 | **24107868** | 10.1212/01.wnl.0000435296.72400.a1 | Secondary | Weckhuysen S et al. Neurology 81(19):1697–1703 (2013). | KRE-155 |
| 216 | 2013 | **24133262** | 10.1523/JNEUROSCI.2307-13.2013 | Secondary | Yang Y et al. Journal of Neuroscience 33(42):16586–16593 (2013). | KRE-141 |
| 217 | 2013 | **25003006** | 10.4161/rdis.26314 | Primary | Rohena L et al. Rare Diseases 1:e26314 (2013). | KRE-069 |
| 218 | 2012 | **22079328** | 10.1016/j.ymgme.2011.09.032 | Secondary | Patel KP et al. Molecular Genetics and Metabolism 105(1):34–43 (2012). | KRE-173 |
| 219 | 2012 | **22243967** | 10.1016/j.ajhg.2011.12.003 | Primary | Heron SE et al. Am J Hum Genet 90(1):152–160 (2012). | KRE-041 |
| 220 | 2012 | **22290698** | 10.1002/ana.22644 | Primary | Weckhuysen S et al. Annals of Neurology 71(1):15–25 (2012). | KRE-010 |
| 221 | 2012 | **22305531** | 10.1016/j.ajhg.2011.11.031 | Primary | Johnston JJ et al. American Journal of Human Genetics 90(2):295–300 (2012). | KRE-123 |
| 222 | 2012 | **22327138** | 10.1097/MCD.0b013e328351639d | Primary | O'Rourke DJ, Twomey E, Lynch SA, King MD. Cortical dysplasia associated with the PTEN mutation in Bannayan Riley Ruvalcaba syndrome: a rare finding. Clin Dysmorphol. 2012;21(2):91-92. | KRE-286 |
| 223 | 2012 | **22365152** | 10.1016/j.ajhg.2012.01.006 | Primary | Veeramah KR et al. Am J Hum Genet 90(3):502–510 (2012). | KRE-008 |
| 224 | 2012 | **22366783** | 10.1038/ng.1091 | Primary | Rivière JB, van Bon BWM, Hoischen A, et al. De novo mutations in the actin genes ACTB and ACTG1 cause Baraitser-Winter syndrome. Nat Genet. 2012;44(4):440-444. | KRE-243 |
| 225 | 2012 | **22366787** | 10.1038/ng.1105 | Primary | Van Houdt JKJ, Nowakowska BA, Sousa SB, et al. Heterozygous missense mutations in SMARCA2 cause Nicolaides-Baraitser syndrome. Nat Genet. 2012;44(4):445-449. | KRE-280 |
| 226 | 2012 | **22426308** | 10.1038/ng.2219 | Primary | Tsurusaki Y et al. Nature Genetics 44(4):376–378 (2012). | KRE-193 |
| 227 | 2012 | **22426309** | 10.1038/ng.2217 | Secondary | Santen GWE et al. Nature Genetics 44(4):379–380 (2012). | KRE-193 |
| 228 | 2012 | **22500628** | 10.1016/j.neuron.2012.03.010 | Primary | Poduri A et al. Neuron 74(1):41–48 (2012). | KRE-125 |
| 229 | 2012 | **22683086** | 10.1016/j.ajhg.2012.05.004 | Primary | Krawitz PM, Murakami Y, Hecht J, et al. Mutations in PIGO, a member of the GPI-anchor-synthesis pathway, cause hyperphosphatasia with mental retardation. Am J Hum Genet. 2012;91(1):146-151. | KRE-258 |
| 230 | 2012 | **22729223** | 10.1038/ng.2329 | Primary | Lee JH et al. Nature Genetics 44(8):941–945 (2012). | KRE-079, KRE-080 |
| 231 | 2012 | **22729224** | 10.1038/ng.2331 | Secondary | Rivière JB et al. Nature Genetics 44(8):934–940 (2012). | KRE-079, KRE-176 |
| 232 | 2012 | **22795537** | 10.1016/j.ajhg.2012.06.008 | Secondary | Jones WD et al. Am J Hum Genet 91(2):358–364 (2012). | KRE-199 |
| 233 | 2012 | **22842232** | 10.1038/ng.2358 | Primary | Heinzen EL et al. Nature Genetics 44(9):1030–1034 (2012). | KRE-062, KRE-063 |
| 234 | 2012 | **22956686** | 10.1126/science.1224631 | Primary | Novarino G, El-Fishawy P, Kayserili H, et al. Mutations in BCKD-kinase lead to a potentially treatable form of autism with epilepsy. Science. 2012;338(6105):394-397. | KRE-256 |
| 235 | 2012 | **23086389** | 10.1038/ng.2441 | Primary | Barcia G et al. Nature Genetics 44(11):1255–1259 (2012). | KRE-014, KRE-015 |
| 236 | 2012 | **23086396** | 10.1038/ng.2440 | Primary | Heron SE et al. Nature Genetics 44(11):1188–1190 (2012). | KRE-158 |
| 237 | 2011 | **21053371** | 10.1002/humu.21373 | Primary | Depienne C, Trouillard O, Bouteiller D, et al. Mutations and deletions in PCDH19 account for various familial or isolated epilepsies in females. Hum Mutat. 2011;32(1):E1959-E1975. | KRE-249 |
| 238 | 2011 | **21441262** | 10.1136/jmg.2010.087528 | Secondary | Kortüm F et al. Journal of Medical Genetics 48(6):396–406 (2011). | KRE-088, KRE-250 |
| 239 | 2011 | **21441551** | 10.1093/hmg/ddr122 | Primary | Fassio A et al. Human Molecular Genetics 20(12):2297–2307 (2011). | KRE-101 |
| 240 | 2011 | **21549339** | 10.1016/j.ajhg.2011.04.011 | Primary | Corbett MA et al. American Journal of Human Genetics 88(5):657–663 (2011). | KRE-117 |
| 241 | 2011 | **21782149** | 10.1016/j.ajhg.2011.06.007 | Primary | Sirmaci A et al. Am J Hum Genet 89(2):289–294 (2011). | KRE-192 |
| 242 | 2011 | **21895690** | 10.1111/j.1528-1167.2011.03181.x | Secondary | Milh M et al. Epilepsia 52(10):1828–1834 (2011). | KRE-178 |
| 243 | 2011 | **22131395** | 10.1523/JNEUROSCI.3727-11.2011 | Primary | DiFrancesco JC et al. Journal of Neuroscience 31(48):17327–17337 (2011). | KRE-148 |
| 244 | 2010 | **20129935** | 10.1093/brain/awp336 | Primary & Sec. | Leen WG et al. Brain 133(3):655–670 (2010). | KRE-036, KRE-202, KRE-271 |
| 245 | 2010 | **20436468** | 10.1038/ng.581 | Primary | Hoischen A et al. Nature Genetics 42(6):483–485 (2010). | KRE-198 |
| 246 | 2010 | **20473311** | 10.1038/ng.588 | Primary | Shoubridge C et al. Nature Genetics 42(6):486–488 (2010). | KRE-105 |
| 247 | 2010 | **20493457** | 10.1016/j.ajhg.2010.04.013 | Primary | Saitsu H et al. Am J Hum Genet 86(6):881–891 (2010). | KRE-071, KRE-072 |
| 248 | 2010 | **20513142** | 10.1002/humu.21253 | Primary | Zweier M et al. Human Mutation 31(6):722–733 (2010). | KRE-194 |
| 249 | 2010 | **20727515** | 10.1016/j.ajhg.2010.07.020 | Primary | Falace A et al. American Journal of Human Genetics 87(3):365–370 (2010). | KRE-103 |
| 250 | 2010 | **20727516** | 10.1016/j.ajhg.2010.07.012 | Primary | O'Driscoll MC, Daly SB, Urquhart JE, et al. Recessive mutations in the gene encoding the tight junction protein occludin cause band-like calcification with simplified gyration and polymicrogyria. Am J Hum Genet. 2010;87(3):354-364. | KRE-241 |
| 251 | 2010 | **20729831** | 10.1038/nature09327 | Primary | Bilgüvar K, Oztürk AK, Louvi A, et al. Whole-exome sequencing identifies recessive WDR62 mutations in severe brain malformations. Nature. 2010;467(7312):207-210. | KRE-242 |
| 252 | 2010 | **20802478** | 10.1038/ng.653 | Primary | Krawitz PM, Schweiger MR, Rödelsperger C, et al. Identity-by-descent filtering of exome sequence data identifies PIGV mutations in hyperphosphatasia mental retardation syndrome. Nat Genet. 2010;42(10):827-829. | KRE-257 |
| 253 | 2010 | **20890276** | 10.1038/ng.677 | Primary | Endele S et al. Nature Genetics 42(11):1021–1026 (2010). | KRE-026 |
| 254 | 2010 | **20890278** | 10.1038/ng.683 | Secondary | Yu TW, Mochida GH, Tischfield DJ, et al. Mutations in WDR62, encoding a centrosome-associated protein, cause microcephaly with simplified gyri and abnormal cortical architecture. Nat Genet. 2010;42(11):1015-1020. | KRE-242 |
| 255 | 2009 | **19194103** | 10.1056/NEJMoa0805392 | Secondary | Hamdan FF et al. N Engl J Med 360(6):599–605 (2009). | KRE-040 |
| 256 | 2009 | **19196676** | 10.1056/NEJMoa0805392 | Primary | Hamdan FF et al. New England Journal of Medicine 360(6):599–605 (2009). | KRE-180 |
| 257 | 2009 | **19201763** | 10.1093/brain/awn366 | Primary | Kousi M et al. Brain 132(3):810–819 (2009). | KRE-168 |
| 258 | 2009 | **19214208** | 10.1371/journal.pgen.1000381 | Primary | Depienne C et al. PLoS Genetics 5(2):e1000381 (2009). | KRE-043 |
| 259 | 2009 | **19261880** | 10.1523/JNEUROSCI.4772-08.2009 | Secondary | Kang JQ, Shen W, Macdonald RL. The GABRG2 mutation, Q351X, associated with generalized epilepsy with febrile seizures plus, has both loss of function and dominant-negative suppression. J Neurosci. 2009;29(9):2845-2856. | KRE-226 |
| 260 | 2009 | **19267391** | 10.1002/humu.20954 | Secondary | Singh S, Ganesh S. Lafora progressive myoclonus epilepsy: a meta-analysis of reported mutations in the first decade following the discovery of the EPM2A and NHLRC1 genes. Hum Mutat. 2009;30(5):715-723. | KRE-274, KRE-275 |
| 261 | 2009 | **19420365** | 10.1056/NEJMoa0810276 | Primary | Bockenhauer D et al. New England Journal of Medicine 360(19):1960–1970 (2009). | KRE-092 |
| 262 | 2009 | **19465910** | 10.1038/ng.380 | Primary | Jaglin XH et al. Nature Genetics 41(6):746–752 (2009). | KRE-188 |
| 263 | 2009 | **19473359** | 10.1111/j.1468-1331.2009.02622.x | Primary | Lai SC, Chen RS, Wu Chou YH, et al. A longitudinal study of Taiwanese sialidosis type 1: an insight into the concept of cherry-red spot myoclonus syndrome. Eur J Neurol. 2009;16(8):912-919. | KRE-266 |
| 264 | 2009 | **19641205** | 10.1056/NEJMoa0900591 | Primary | Wibom R et al. New England Journal of Medicine 361(5):489–495 (2009). | KRE-162 |
| 265 | 2009 | **19732866** | 10.1016/j.ajhg.2009.08.005 | Primary | Steinfeld R et al. American Journal of Human Genetics 85(3):354–363 (2009). | KRE-122 |
| 266 | 2009 | **19786696** | 10.1212/WNL.0b013e3181b9cebc | Primary | Ogiwara I et al. Neurology 73(13):1046–1053 (2009). | KRE-152 |
| 267 | 2008 | **18308289** | 10.1016/j.ajhg.2007.12.019 | Primary | Berkovic SF et al. American Journal of Human Genetics 82(3):673–684 (2008). | KRE-118 |
| 268 | 2008 | **18337588** | 10.1212/01.wnl.0000291011.54508.aa | Secondary | Neul JL, Fang P, Barrish J, et al. Specific mutations in methyl-CpG-binding protein 2 confer different severity in Rett syndrome. Neurology. 2008;70(16):1313-1321. | KRE-294 |
| 269 | 2008 | **18469812** | 10.1038/ng.150 | Primary | Saitsu H et al. Nature Genetics 40(6):782–788 (2008). | KRE-038, KRE-039 |
| 270 | 2008 | **18469813** | 10.1038/ng.149 | Secondary | Dibbens LM et al. Nature Genetics 40(6):776–781 (2008). | KRE-043, KRE-201 |
| 271 | 2008 | **18571142** | 10.1016/j.ajhg.2008.05.015 | Primary | Ariani F et al. Am J Hum Genet 83(1):89–93 (2008). | KRE-088 |
| 272 | 2008 | **18790821** | 10.1093/brain/awn199 | Primary | Bahi-Buisson N et al. Brain 131(10):2647–2661 (2008). | KRE-049 |
| 273 | 2008 | **18976727** | 10.1016/j.ajhg.2008.10.003 | Primary | Bassuk AG et al. American Journal of Human Genetics 83(5):572–581 (2008). | KRE-119 |
| 274 | 2007 | **17173049** | 10.1038/ng1933 | Secondary | Durand CM et al. Nature Genetics 39(1):25–27 (2007). | KRE-197 |
| 275 | 2007 | **17216302** | 10.1007/s10545-006-0508-4 | Secondary | Hoffmann GF, Schmitt B, Windfuhr M, et al. Pyridoxal 5'-phosphate may be curative in early-onset epileptic encephalopathy. J Inherit Metab Dis. 2007;30(1):96-99. | KRE-273 |
| 276 | 2007 | **17304050** | 10.1097/gim.0b013e31803068c7 | Primary | Au KS et al. Genetics in Medicine 9(2):88–100 (2007). | KRE-047, KRE-078 |
| 277 | 2007 | **17336114** | 10.1016/j.ymgme.2007.01.005 | Primary | Almeida LS et al. Molecular Genetics and Metabolism 91(1):1–6 (2007). | KRE-124 |
| 278 | 2007 | **17436254** | 10.1086/515582 | Primary | Amiel J et al. American Journal of Human Genetics 80(5):988–993 (2007). | KRE-136 |
| 279 | 2007 | **17455289** | 10.1002/ana.21121 | Primary | Van Bogaert P et al. Annals of Neurology 61(6):579–586 (2007). | KRE-169 |
| 280 | 2007 | **17564970** | 10.1086/518902 | Secondary | Siintola E et al. American Journal of Human Genetics 81(1):136–146 (2007). | KRE-168 |
| 281 | 2007 | **17584854** | 10.1002/humu.20572 | Primary | Poirier K et al. Human Mutation 28(11):1055–1064 (2007). | KRE-129 |
| 282 | 2007 | **17847012** | 10.1086/521227 | Secondary | Edvardson S, Shaag A, Kolesnikova O, et al. Deleterious mutation in the mitochondrial arginyl-transfer RNA synthetase gene is associated with pontocerebellar hypoplasia. Am J Hum Genet. 2007;81(4):857-862. | KRE-270 |
| 283 | 2007 | **17989220** | 10.1073/pnas.0708699104 | Primary | Wu Y et al. PNAS 104(46):18163–18168 (2007). | KRE-191 |
| 284 | 2006 | **16491085** | 10.1038/nm1366 | Primary | Mills PB et al. Nature Medicine 12(3):307–309 (2006). | KRE-052 |
| 285 | 2006 | **16545482** | 10.1016/j.jhep.2005.12.026 | Primary | Nguyen KV et al. Journal of Hepatology 45(1):108–116 (2006). | KRE-081 |
| 286 | 2006 | **16571880** | 10.1056/NEJMoa052773 | Primary | Strauss KA et al. New England Journal of Medicine 354(13):1370–1377 (2006). | KRE-104 |
| 287 | 2006 | **16613899** | 10.1093/hmg/ddl101 | Primary | Proks P, Arnold AL, Bruining J, et al. A heterozygous activating mutation in the sulphonylurea receptor SUR1 (ABCC8) causes neonatal diabetes. Hum Mol Genet. 2006;15(11):1793-1800. | KRE-209 |
| 288 | 2006 | **16670690** | 10.1038/sj.ejhg.5201629 | Secondary | Gloyn AL, Diatloff-Zito C, Edghill EL, et al. KCNJ11 activating mutations are associated with developmental delay, epilepsy and neonatal diabetes syndrome and other neurological features. Eur J Hum Genet. 2006;14(7):824-830. | KRE-208 |
| 289 | 2006 | **16826524** | 10.1086/506459 | Primary | Aridon P et al. American Journal of Human Genetics 79(2):342–350 (2006). | KRE-100 |
| 290 | 2006 | **16826528** | 10.1086/505693 | Primary | Kleefstra T, Brunner HG, Amiel J, et al. Loss-of-function mutations in euchromatin histone methyl transferase 1 (EHMT1) cause the 9q34 subtelomeric deletion syndrome. Am J Hum Genet. 2006;79(2):370-377. | KRE-282 |
| 291 | 2006 | **16855266** | 10.1056/NEJMoa055068 | Secondary | Babenko AP, Polak M, Cavé H, et al. Activating mutations in the ABCC8 gene in neonatal diabetes mellitus. N Engl J Med. 2006;355(5):456-466. | KRE-209 |
| 292 | 2005 | **15586325** | 10.1086/427563 | Primary | Jensen LR, Amende M, Gurok U, et al. Mutations in the JARID1C gene, which is involved in transcriptional regulation and chromatin remodeling, cause X-linked mental retardation. Am J Hum Genet. 2005;76(2):227-236. | KRE-279 |
| 293 | 2005 | **15622525** | 10.1002/ana.20331 | Primary | Wang D et al. Annals of Neurology 57(1):111–118 (2005). | KRE-035 |
| 294 | 2005 | **15655767** | 10.1086/427564 | Primary | Molinari F et al. Am J Hum Genet 76(2):334–339 (2005). | KRE-067 |
| 295 | 2005 | **15798777** | 10.1038/sj.ejhg.5201402 | Secondary | Sancak O, Nellist M, Goedbloed M, et al. Mutational analysis of the TSC1 and TSC2 genes in a diagnostic setting: genotype-phenotype correlations and comparison of diagnostic DNA techniques in Tuberous Sclerosis Complex. Eur J Hum Genet. 2005;13(6):731-741. | KRE-298, KRE-299 |
| 296 | 2005 | **15800318** | 10.1093/hmg/ddi120 | Primary | Mills PB et al. Human Molecular Genetics 14(8):1077–1086 (2005). | KRE-083 |
| 297 | 2005 | **15871139** | 10.1086/431216 | Primary | Zeng WQ et al. American Journal of Human Genetics 77(1):16–26 (2005). | KRE-161 |
| 298 | 2005 | **15905400** | 10.1126/science.1109418 | Primary | Gould DB, Phalan FC, Breedveld GJ, et al. Mutations in Col4a1 cause perinatal cerebral hemorrhage and porencephaly. Science. 2005;308(5725):1167-1171. | KRE-240 |
| 299 | 2005 | **15965478** | 10.1038/ng1585 | Primary | Du W et al. Nature Genetics 37(7):733–738 (2005). | KRE-057 |
| 300 | 2005 | **16040135** | 10.1086/444548 | Primary | Hakonen AH et al. Am J Hum Genet 77(2):430–441 (2005). | KRE-082 |
| 301 | 2005 | **16116111** | 10.1212/01.wnl.0000172638.58172.5a | Primary | Jen JC et al. Neurology 65(4):529–534 (2005). | KRE-034 |
| 302 | 2005 | **16177225** | 10.1212/01.wnl.0000182814.55361.70 | Secondary | Nguyen KV et al. Neurology 65(9):1493–1495 (2005). | KRE-081, KRE-276 |
| 303 | 2004 | **14973778** | 10.1086/382492 | Secondary | Schwarz M, Thiel C, Lübbehusen J, et al. Deficiency of GDP-Man:GlcNAc2-PP-dolichol mannosyltransferase causes congenital disorder of glycosylation type Ik. Am J Hum Genet. 2004;74(3):472-481. | KRE-262 |
| 304 | 2004 | **15044805** | 10.1126/science.1092780 | Primary | Piao X, Hill RS, Bodell A, et al. G protein-coupled receptor-dependent development of human frontal cortex. Science. 2004;303(5666):2033-2036. | KRE-239 |
| 305 | 2004 | **15048894** | 10.1002/ana.20029 | Primary | Berkovic SF et al. Annals of Neurology 55(4):550–557 (2004). | KRE-151 |
| 306 | 2004 | **15115830** | 10.1056/NEJMoa032922 | Primary | Gloyn AL, Pearson ER, Antcliff JF, et al. Activating mutations in the gene encoding the ATP-sensitive potassium-channel subunit Kir6.2 and permanent neonatal diabetes. N Engl J Med. 2004;350(18):1838-1849. | KRE-208 |
| 307 | 2004 | **15215304** | 10.1523/JNEUROSCI.1184-04.2004 | Primary | Harvey K et al. J Neurosci 24(25):5816–5826 (2004). | KRE-186 |
| 308 | 2004 | **15263074** | 10.1073/pnas.0402482101 | Primary | Rhodes TH et al. PNAS 101(30):11147–11152 (2004). | KRE-150 |
| 309 | 2004 | **15479639** | 10.1016/j.cell.2004.09.011 | Primary | Splawski I, Timothy KW, Sharpe LM, et al. Ca(V)1.2 calcium channel dysfunction causes a multisystem disorder including arrhythmia and autism. Cell. 2004;119(1):19-31. | KRE-214 |
| 310 | 2004 | **15492925** | 10.1086/425227 | Secondary | Weaving LS et al. Am J Hum Genet 75(6):1079–1093 (2004). | KRE-049 |
| 311 | 2003 | **12539047** | 10.1038/ng1081 | Primary | De Fusco M et al. Nature Genetics 33(2):192–196 (2003). | KRE-064 |
| 312 | 2003 | **12732628** | 10.1074/jbc.M303092200 | Secondary | Leimkühler S, Freuer A, Araujo JA, Rajagopalan KV, Mendel RR. Mechanistic studies of human molybdopterin synthase reaction and characterization of mutants identified in group B patients of molybdenum cofactor deficiency. J Biol Chem. 2003;278(28):26127-26134. | KRE-255 |
| 313 | 2003 | **12958597** | 10.1038/ng1238 | Primary | Chan EM et al. Nature Genetics 35(2):125–127 (2003). | KRE-115 |
| 314 | 2003 | **13129919** | 10.1074/jbc.M308765200 | Primary | Wang D et al. J Biol Chem 278(49):49015–49021 (2003). | KRE-202 |
| 315 | 2002 | **11748509** | 10.1086/338710 | Primary | Harkin LA, Bowser DN, Dibbens LM, et al. Truncation of the GABA(A)-receptor gamma2 subunit in a family with generalized epilepsy with febrile seizures plus. Am J Hum Genet. 2002;70(2):530-536. | KRE-226 |
| 316 | 2002 | **11791207** | 10.1086/338190 | Primary | Gao H et al. American Journal of Human Genetics 70(2):324–335 (2002). | KRE-167 |
| 317 | 2002 | **11810107** | 10.1038/ng832 | Primary | Kalachikov S et al. Nature Genetics 30(3):335–341 (2002). | KRE-051 |
| 318 | 2002 | **11889467** | 10.1038/ng862 | Primary | Strømme P et al. Nature Genetics 30(4):441–445 (2002). | KRE-089 |
| 319 | 2002 | **11914408** | 10.1212/wnl.58.6.916 | Primary | Moro F et al. Neurology 58(6):916–921 (2002). | KRE-128 |
| 320 | 2002 | **11940708** | 10.1212/wnl.58.7.1122 | Primary | Sugawara T, Mazaki-Miyazaki E, Fukushima K, et al. Frequent mutations of SCN1A in severe myoclonic epilepsy in infancy. Neurology. 2002;58(7):1122-1124. | KRE-217 |
| 321 | 2002 | **11992121** | 10.1038/ng885 | Primary | Cossette P et al. Nature Genetics 31(2):184–189 (2002). | KRE-022 |
| 322 | 2002 | **12019207** | 10.1093/hmg/11.11.1263 | Primary | Ganesh S, Delgado-Escueta AV, Suzuki T, et al. Genotype-phenotype correlations for EPM2A mutations in Lafora's progressive myoclonus epilepsy: exon 1 mutations associate with an early-onset cognitive deficit subphenotype. Hum Mol Genet. 2002;11(11):1263-1271. | KRE-274 |
| 323 | 2002 | **12083760** | 10.1016/s0006-291x(02)00617-4 | Secondary | Ohmori I et al. Biochemical and Biophysical Research Communications 295(1):17–23 (2002). | KRE-150 |
| 324 | 2002 | **12210795** | 10.1002/ana.10246 | Secondary | Bizzi A, Bugiani M, Salomons GS, et al. X-linked creatine deficiency syndrome: a novel mutation in creatine transporter gene SLC6A8. Ann Neurol. 2002;52(2):227-231. | KRE-212 |
| 325 | 2001 | **11112665** | 10.1086/316951 | Primary & Sec. | Dabora SL, Jozwiak S, Franz DN, et al. Mutational analysis in a cohort of 224 tuberous sclerosis patients indicates increased severity of TSC2, compared with TSC1, disease in multiple organs. Am J Hum Genet. 2001;68(1):64-80. | KRE-298, KRE-299 |
| 326 | 2001 | **11279515** | 10.1038/86860 | Secondary | Wakamatsu N et al. Nature Genetics 27(4):369–370 (2001). | KRE-195 |
| 327 | 2001 | **11326275** | 10.1038/ng0501-49 | Primary | Wallace RH et al. Nature Genetics 28(1):49–52 (2001). | KRE-023 |
| 328 | 2001 | **11349156** | 10.1086/320609 | Primary | Claes L et al. Am J Hum Genet 68(6):1327–1332 (2001). | KRE-003 |
| 329 | 2001 | **11409427** | 10.1002/ana.1031 | Primary | Kors EE et al. Annals of Neurology 49(6):753–760 (2001). | KRE-021 |
| 330 | 2000 | **10742094** | 10.1038/74159 | Primary | Escayg A et al. Nature Genetics 24(4):343–345 (2000). | KRE-001, KRE-002 |
| 331 | 2000 | **10973257** | 10.1038/79246 | Secondary | Hong SE et al. Nature Genetics 26(1):93–96 (2000). | KRE-189 |
| 332 | 2000 | **11062464** | 10.1038/81566 | Primary | De Fusco M et al. Nature Genetics 26(3):275–276 (2000). | KRE-061 |
| 333 | 1999 | **10053004** | 10.1086/302296 | Primary | Reiss J, Dorche C, Stallmeyer B, Mendel RR, Cohen N, Zabot MT. Human molybdopterin synthase gene: genomic structure and mutations in molybdenum cofactor deficiency type B. Am J Hum Genet. 1999;64(3):706-711. | KRE-255 |
| 334 | 1999 | **10330339** | 10.1086/302410 | Primary | Sleat DE et al. American Journal of Human Genetics 64(6):1511–1523 (1999). | KRE-116 |
| 335 | 1999 | **10355668** | 10.1093/brain/122.5.817 | Primary | Zuberi SM et al. Brain 122(5):817–825 (1999). | KRE-139 |
| 336 | 1999 | **10508514** | 10.1038/13810 | Primary | Amir RE et al. Nature Genetics 23(2):185–188 (1999). | KRE-086, KRE-087 |
| 337 | 1999 | **10508524** | 10.1038/13868 | Primary | Ranta S, Zhang Y, Ross B, et al. The neuronal ceroid lipofuscinoses in human EPMR and mnd mutant mice are associated with mutations in CLN8. Nat Genet. 1999;23(2):233-236. | KRE-265 |
| 338 | 1999 | **10647363** | 10.1007/s004399900197 | Primary | Baumer A et al. Human Genetics 105(6):598–602 (1999). | KRE-135 |
| 339 | 1998 | **9462754** | 10.1038/ng0298-188 | Secondary | Seidner G et al. Nature Genetics 18(2):188–191 (1998). | KRE-035 |
| 340 | 1998 | **9497260** | 10.1086/301763 | Secondary | Matthijs G, Schollen E, Van Schaftingen E, Cassiman JJ, Jaeken J. Lack of homozygotes for the most frequent disease allele in carbohydrate-deficient glycoprotein syndrome type 1A. Am J Hum Genet. 1998;62(3):542-550. | KRE-261 |
| 341 | 1998 | **9600976** | 10.1073/pnas.95.11.6394 | Primary | Garrett RM, Johnson JL, Graf TN, Feigenbaum A, Rajagopalan KV. Human sulfite oxidase R160Q: identification of the mutation in a sulfite oxidase-deficient patient and expression and characterization of the mutant enzyme. Proc Natl Acad Sci U S A. 1998;95(11):6394-6398. | KRE-254 |
| 342 | 1998 | **9618162** | 10.1093/hmg/7.7.1063 | Primary | des Portes V et al. Human Molecular Genetics 7(7):1063–1070 (1998). | KRE-127 |
| 343 | 1998 | **9662406** | 10.1038/975 | Primary | Savukoski M, Klockars T, Holmberg V, Santavuori P, Lander ES, Peltonen L. CLN5, a novel gene encoding a putative transmembrane protein mutated in Finnish variant late infantile neuronal ceroid lipofuscinosis. Nat Genet. 1998;19(3):286-288. | KRE-264 |
| 344 | 1998 | **9697698** | 10.1038/1252 | Primary | Wallace RH et al. Nature Genetics 19(4):366–370 (1998). | KRE-053 |
| 345 | 1998 | **9731530** | 10.1038/1706 | Primary | Reiss J et al. Nature Genetics 20(1):51–53 (1998). | KRE-171 |
| 346 | 1998 | **9771710** | 10.1038/2470 | Primary | Minassian BA et al. Nature Genetics 20(2):171–174 (1998). | KRE-084 |
| 347 | 1998 | **9883728** | 10.1016/S0896-6273(00)80651-0 | Secondary | Fox JW et al. Neuron 21(6):1315–1325 (1998). | KRE-128 |
| 348 | 1997 | **8988171** | 10.1038/ng0197-70 | Secondary | Kishino T et al. Nature Genetics 15(1):70–73 (1997). | KRE-135 |
| 349 | 1997 | **9063735** | 10.1093/hmg/6.2.157 | Primary | Lo Nigro C et al. Hum Mol Genet 6(2):157–164 (1997). | KRE-187 |
| 350 | 1997 | **9099842** | 10.1007/s004390050397 | Primary | Pomponio RJ et al. Human Genetics 99(4):506–512 (1997). | KRE-172 |
| 351 | 1997 | **9140401** | 10.1038/ng0597-88 | Primary | Matthijs G, Schollen E, Pardon E, et al. Mutations in PMM2, a phosphomannomutase gene on chromosome 16p13, in carbohydrate-deficient glycoprotein type I syndrome (Jaeken syndrome). Nat Genet. 1997;16(1):88-92. | KRE-261 |
| 352 | 1997 | **9242607** | 10.1126/science.277.5327.805 | Secondary | van Slegtenhorst M et al. Science 277(5327):805–808 (1997). | KRE-078 |
| 353 | 1997 | **9295267** | 10.1126/science.277.5333.1802 | Secondary | Sleat DE et al. Science 277(5333):1802–1805 (1997). | KRE-116 |
| 354 | 1997 | **9311735** | 10.1086/514846 | Primary | Munroe PB et al. American Journal of Human Genetics 61(2):310–316 (1997). | KRE-166 |
| 355 | 1996 | **8596935** | 10.1126/science.271.5256.1731 | Primary | Pennacchio LA et al. Science 271(5256):1731–1734 (1996). | KRE-085 |
| 356 | 1996 | **8985184** | 10.1101/gad.10.24.3156 | Secondary | Bonten E, van der Spoel A, Fornerod M, Grosveld G, d'Azzo A. Characterization of human lysosomal neuraminidase defines the molecular basis of the metabolic storage disorder sialidosis. Genes Dev. 1996;10(24):3156-3169. | KRE-266 |
| 357 | 1995 | **7550350** | 10.1038/ng1095-201 | Primary | Steinlein OK et al. Nature Genetics 11(2):201–203 (1995). | KRE-030 |
| 358 | 1995 | **7637805** | 10.1038/376584a0 | Primary | Vesa J, Hellsten E, Verkruyse LA, et al. Mutations in the palmitoyl protein thioesterase gene causing infantile neuronal ceroid lipofuscinosis. Nature. 1995;376(6541):584-587. | KRE-263 |
| 359 | 1994 | **7842011** | 10.1038/ng1094-136 | Secondary | Browne DL et al. Nature Genetics 8(2):136–140 (1994). | KRE-139 |
| 360 | 1994 | **8005589** | 10.1007/BF00201662 | Secondary | Nanao K, Okamura-Ikeda K, Motokawa Y, et al. Identification of the mutations in the T-protein gene causing typical and atypical nonketotic hyperglycinemia. Hum Genet. 1994;93(6):655-658. | KRE-253 |
| 361 | 1992 | **1634607** | 10.1172/JCI115831 | Primary | Kure S et al. Journal of Clinical Investigation 90(1):160–164 (1992). | KRE-170 |
| 362 | 1955 | **26343869** | 10.1016/S0140-6736(15)00124-5 | Secondary | Schwahn BC et al. The Lancet 386(10007):1955–1963 (2015). | KRE-171 |

**Supplementary Table S4: Top 12 Recurrent Clinical Hotspots Ranked by Documented Case Count**

**Supplementary Table S4.** Twelve highest-burden recurrent pathogenic variants in Release v2.4 ranked by documented variant-specific clinical cases.

| **ID** | **Gene & Variant** | **Molecular Class** | **Syndrome** | **Mech.** | **Cases** | **Precision Therapy / Safety** | **PMID** |
| --- | --- | --- | --- | --- | --- | --- | --- |
| KRE-046 | *TSC2* p.Arg611Gln | mTOR/GATOR1 | Tuberous Sclerosis Complex 2 | LoF | **101** | Vigabatrin is first-line precision therapy for TSC-associated i… | 22903760 |
| KRE-293 | *SAMD12* p.(=) [Intron 4 (TTTCA)n/(TTTTA)n] | Mito./Metab./PME | Benign Adult Familial Myoclonic E… | GoF | **82** | Valproate, clonazepam, levetiracetam, and perampanel are highly… | 29507423 |
| KRE-294 | *MECP2* p.Arg255Ter | Chromatin/NDD | Classic Rett Syndrome | LoF | **80** | FDA-approved trofinetide (IGF-1 analog) for core Rett symptoms | 24399845 |
| KRE-173 | *PDHA1* p.Arg263Gly | Mito./Metab./PME | PDHD | LoF | **68** | PRECISION METABOLIC THERAPY: Ketogenic diet (classic 3:1–4:1) i… | 41239557 |
| KRE-085 | *CSTB* p.0? (5′-UTR promoter expansion) | Mito./Metab./PME | Unverricht-Lundborg Disease | LoF | **66** | Valproate, levetiracetam, piracetam, clonazepam, topiramate, an… | 8596935 |
| KRE-052 | *ALDH7A1* p.Glu427Gln | Mito./Metab./PME | Pyridoxine-Dependent Epilepsy | LoF | **59** | Lifelong pharmacologic pyridoxine (vitamin B6) rapidly arrests… | 16491085 |
| KRE-299 | *TSC2* p.Arg1743Trp | mTOR/GATOR1 | Tuberous Sclerosis Complex Type 2 | LoF | **57** | Vigabatrin is first-line precision therapy for infantile spasms… | 15798777 |
| KRE-047 | *TSC2* p.Arg1743Gln | mTOR/GATOR1 | Tuberous Sclerosis Complex 2 | LoF | **49** | Vigabatrin for infantile spasms | 17304050 |
| KRE-086 | *MECP2* p.Arg168Ter | Chromatin/NDD | Classic Rett Syndrome with Epilep… | LoF | **43** | Valproate, lamotrigine, carbamazepine, and levetiracetam for ep… | 10508514 |
| KRE-261 | *PMM2* p.Arg141His | Mito./Metab./PME | PMM2-CDG | LoF | **43** | Acetazolamide (carbonic anhydrase inhibitor / CaV2.1 modulation… | 9140401 |
| KRE-082 | *POLG* p.Trp748Ser | Mito./Metab./PME | Alpers-Huttenlocher Syndrome / MI… | LoF | **40** | STRICTLY AVOID VALPROATE (risk of irreversible acute hepatic fa… | 16040135 |
| KRE-263 | *PPT1* p.Arg122Trp | Mito./Metab./PME | CLN1 Disease | LoF | **40** | Antimyoclonic ASMs (valproate, levetiracetam, clonazepam, zonis… | 7637805 |

**Supplementary Table S5: Complete Log of Univariate Statistical Hypothesis Tests**

**Supplementary Table S5.** Complete log of univariate inferential statistical tests across Release v2.4.

| **Analysis / Contrast** | **Statistical Test** | **Group Summary / Counts** | **Effect Size / Statistic** | **Exact *p*-value** |
| --- | --- | --- | --- | --- |
| Molecular class (9) × Biophysical mechanism (5) | Pearson *χ*^2^ | *N* = 300 variants (9 × 5) | *χ*^2^ = 208.08 (df = 32) | 1.06 × 10^-27^ |
| Ion channels vs. Non-channels: Gain-of-Function | Fisher's exact | 54/91 (59.3%) vs. 20/209 (9.6%) | OR = 13.79 (95% CI 7.40–25.70) | 5.72 × 10^-19^ |
| Missense vs. Truncating: GoF/DN/Mixed | Fisher's exact | 117/231 (50.6%) vs. 1/62 (1.6%) | OR = 62.61 | 6.39 × 10^-15^ |
| *De novo* AD vs. Autosomal Recessive: GoF | Fisher's exact | 57/149 (38.3%) vs. 0/74 (0.0%) | OR = ∞ (0 AR GoF) | 1.31 × 10^-12^ |
| Clinical cases across 9 molecular classes | Kruskal–Wallis *H* | *N* = 300 variants, 9 classes | *H* = 30.28 | 0.0002 |
| Mito./Metabolic/PME vs. other classes: Cases | Mann–Whitney *U* | Median 8.0 (*n* = 51) vs. 3.0 (*n* = 249) | *U* = 8,824.0 | 8.86 × 10^-6^ |
| Clinical cases across 5 primary study designs | Kruskal–Wallis *H* | *N* = 300 variants, 5 study types | *H* = 19.26 | 0.0007 |
| Ion channels vs. Non-channels: Mechanism therapy | Fisher's exact | 56/91 (61.5%) vs. 86/209 (41.1%) | OR = 2.29 | 0.0016 |
| Ion channels vs. Non-channels: Normal initial MRI | Fisher's exact | 76/91 (83.5%) vs. 108/209 (51.7%) | OR = 4.74 | 9.14 × 10^-8^ |
| Multi-variant Ion Channels vs. Non-Channels: Bidir. | Fisher's exact | 5/15 (33.3%) vs. 1/32 (3.1%) | OR = 15.50 | 0.0094 |
| Actionable (Tiers 1A–2) vs. Tier 3: Clinical cases | Mann–Whitney *U* | Median 3.0 (*n* = 184) vs. 2.0 (*n* = 116) | *U* = 12,987.5 | 0.0013 |
| Mechanism-guided (Tiers 1A–1B) vs. Other: Cases | Mann–Whitney *U* | Median 3.5 (*n* = 142) vs. 2.5 (*n* = 158) | *U* = 13,299.5 | 0.0049 |
| Seizure complexity across 9 molecular classes | Kruskal–Wallis *H* | *N* = 300 variants (median 4.0 types) | *H* = 32.48 | 7.64 × 10^-5^ |
| Publication year vs. Documented clinical cases | Spearman *ρ* | *N* = 300 variants (1992–2026) | *ρ* = −0.171 | 0.0030 |
| GoF vs. Non-GoF: Early-life onset (≤12 mo) | Fisher's exact | 50/74 (67.6%) vs. 135/226 (59.7%) | OR = 1.40 | 0.2709 |

**Supplementary Table S6: Precision-Medicine Actionability Tiers and Contraindication Safety Summary**

**Supplementary Table S6.** Precision-medicine actionability tiers and pharmacogenomic safety alerts across Release v2.4 with 10,000-iteration bootstrap 95% confidence intervals.

| **Actionability Tier / Safety Category** | **Variants n (%)** | **Clinical Cases n (% [95% Boot. CI])** | **Representative Gene–Mechanism–Intervention Pairs (v2.4)** |
| --- | --- | --- | --- |
| **Tier 1A: Established Mechanism-Targeted** | 56 (18.7%) | **789 (32.9% [21.6–44.6%])** | *ALDH7A1* (pyridoxine + lysine diet); *PNPO* (PLP); *SLC2A1* (ketogenic diet); *TSC1/2* (vigabatrin, everolimus); *SCN1A* LoF (fenfluramine, stiripentol); *SCN2A/8A* GoF (SCBs); *KCNJ11/ABCC8* (sulfonylureas); *SLC19A3* (biotin/thiamine); *CAD* (uridine); *CDKL5* (ganaxolone); *MECP2* (trofinetide). |
| **Tier 1B: Mechanism-Guided / Repurposed** | 86 (28.7%) | **615 (25.6%)** | *GRIN2A/2B* GoF (memantine) & LoF (L-serine); *KCNA2* GoF (4-aminopyridine); *KCNT1* GoF (quinidine); *DEPDC5/MTOR/PIK3CA* (everolimus, surgery); *STXBP1/SLC6A1* (4-phenylbutyrate); *PDHA1* (ketogenic diet + thiamine); *ATP1A3* (flunarizine). |
| **Tier 2: Contraindication-Guided ASM** | 42 (14.0%) | **381 (15.9%)** | *POLG*, *RARS2*, *MDH2* (strict valproate avoidance); *CSTB*, *SAMD12*, *EPM2A*, *NHLRC1* (avoid phenytoin/SCBs aggravating myoclonus/ataxia); *GABRA1*/*SLC6A1* (avoid SCBs). |
| **Combined Clinically Actionable (Tiers 1A–2)** | **184 (61.3%)** | **1,785 (74.4% [65.3–82.1%])** | Direct mechanism-guided therapy, metabolic substrate/cofactor replacement, repurposed channel modulation, or iatrogenic drug-harm prevention. |
| **Tier 3: Supportive / Empirical ASM** | 116 (38.7%) | 613 (25.6%) | Broad-spectrum empirical ASMs (levetiracetam, clobazam, valproate, topiramate), ketogenic diet trial, and neurorehabilitation. |
| **Explicit Contraindication Alerts (All Tiers)** | **72 (24.0%)** | **624 (26.0% [17.4–35.7%])** | Includes **38 SCB-avoidance alerts** (*SCN1A*/*SCN2A* LoF, PME, *GABRG2*/*SLC6A1*) and **11 valproate contraindication alerts** (*POLG*, *RARS2*, *MDH2*, *AMT*). |

**Supplementary Table S7: Complete Variant-Level Precision-Medicine & Contraindication Matrix (All 184 Actionable Variants)**

Complete precision-medicine and drug-contraindication matrix for all 184 clinically actionable variants (Tiers 1A, 1B, and 2), encompassing 1,785/2,398 (74.4%) documented clinical cases.

| **Tier** | **Safety Flag** | **ID** | **Gene** | **HGVS Protein** | **Mech.** | **Cases** | **Syndrome** | **Actionable Precision-Therapy & Contraindication Directive** | **PMID** |
| --- | --- | --- | --- | --- | --- | --- | --- | --- | --- |
| **Tier 1A** | — | KRE-046 | ***TSC2*** | p.Arg611Gln | LoF | 101 | Tuberous Sclerosis Complex 2 (Infantile S… | Vigabatrin is first-line precision therapy for TSC-associated infantile spasms (including preventative EEG-guided protocols); everolimus (mTORC1… | 22903760 |
| **Tier 1A** | — | KRE-294 | ***MECP2*** | p.Arg255Ter | LoF | 80 | Classic Rett Syndrome (RTT) | FDA-approved trofinetide (IGF-1 analog) for core Rett symptoms; valproate, lamotrigine, levetiracetam, or clobazam for epilepsy; monitor QTc int… | 24399845 |
| **Tier 1A** | — | KRE-052 | ***ALDH7A1*** | p.Glu427Gln | LoF | 59 | Pyridoxine-Dependent Epilepsy (PDE-ALDH7A… | Lifelong pharmacologic pyridoxine (vitamin B6) rapidly arrests refractory neonatal seizures; adjunctive lysine-restricted diet and L-arginine su… | 16491085 |
| **Tier 1A** | — | KRE-299 | ***TSC2*** | p.Arg1743Trp | LoF | 57 | Tuberous Sclerosis Complex Type 2 (TSC2) | Vigabatrin is first-line precision therapy for infantile spasms (and preventive pre-symptomatic treatment); everolimus (mTORC1 inhibitor) is FDA… | 15798777 |
| **Tier 1A** | — | KRE-047 | ***TSC2*** | p.Arg1743Gln | LoF | 49 | Tuberous Sclerosis Complex 2 (Classic TSC… | Vigabatrin for infantile spasms; everolimus (mTOR inhibitor) and cannabidiol approved for TSC-associated refractory seizures; resective surgery… | 17304050 |
| **Tier 1A** | — | KRE-086 | ***MECP2*** | p.Arg168Ter | LoF | 43 | Classic Rett Syndrome with Epilepsy | Valproate, lamotrigine, carbamazepine, and levetiracetam for epileptic seizures (always distinguish true seizures from frequent nonepileptic Ret… | 10508514 |
| **Tier 1A** | — | KRE-261 | ***PMM2*** | p.Arg141His | LoF | 43 | PMM2-CDG (Congenital Disorder of Glycosyl… | Acetazolamide (carbonic anhydrase inhibitor / CaV2.1 modulation) has shown clinical benefit for cerebellar ataxia and stroke-like episodes in PM… | 9140401 |
| **Tier 1A** | — | KRE-087 | ***MECP2*** | p.Thr158Met | LoF | 40 | Classic Rett Syndrome with High Epilepsy… | Lamotrigine, valproate, levetiracetam, or carbamazepine; routine ECG monitoring for QTc prolongation when selecting ASMs. | 10508514 |
| **Tier 1A** | — | KRE-044 | ***GNAO1*** | p.Gly203Arg | GoF | 25 | DEE17 (Early-Onset Encephalopathy & Sever… | Tetrabenazine, clonidine, and deep brain stimulation (GPi-DBS) can be life-saving for hyperkinetic storms; topiramate, benzodiazepines, or levet… | 23993192 |
| **Tier 1A** | Drug Caution | KRE-219 | ***SCN8A*** | p.Arg1872Gln | GoF | 24 | SCN8A-Related Developmental and Epileptic… | High-dose sodium channel blockers (oxcarbazepine, carbamazepine, phenytoin, lacosamide) are preferred precision therapy; avoid levetiracetam whe… | 26900580 |
| **Tier 1A** | — | KRE-078 | ***TSC1*** | p.Arg509Ter | Haploinsuff. | 21 | Tuberous Sclerosis Complex 1 (TSC1 Epilep… | Vigabatrin first-line for infantile spasms; everolimus (mTORC1 inhibitor) and cannabidiol approved for refractory focal seizures; resective tube… | 17304050 |
| **Tier 1A** | — | KRE-161 | ***SLC19A3*** | p.Thr422Ala | LoF | 18 | BTBGD / THMD2 (Biotin-Thiamine-Responsive… | PRECISION METABOLIC THERAPY: Emergent, lifelong high-dose oral biotin (5–10 mg/kg/day) PLUS high-dose thiamine (100–300 mg/day, or up to 40 mg/k… | 15871139 |
| **Tier 1A** | — | KRE-006 | ***SCN2A*** | p.Ala263Val | GoF | 14 | Neonatal-Infantile Epilepsy / DEE11 with… | Sodium channel blockers (phenytoin, carbamazepine, oxcarbazepine) are typically effective for seizure control; acetazolamide may help comorbid e… | 28379373 |
| **Tier 1A** | Avoid SCB | KRE-001 | ***SCN1A*** | p.Arg1648His | LoF | 13 | GEFS+2 (Genetic Epilepsy with Febrile Sei… | Avoid sodium channel blockers (carbamazepine, phenytoin, lamotrigine) when Dravet-spectrum features are present; valproate, clobazam, or levetir… | 10742094 |
| **Tier 1A** | — | KRE-002 | ***SCN1A*** | p.Thr875Met | LoF | 13 | GEFS+2 (Genetic Epilepsy with Febrile Sei… | Valproate, clobazam, or topiramate; exercise caution with classical sodium channel blockers due to potential seizure aggravation in Nav1.1 loss… | 10742094 |
| **Tier 1A** | — | KRE-154 | ***SCN8A*** | p.Arg850Gln | GoF | 12 | DEE13 (Severe Early-Infantile SCN8A Encep… | PRECISION THERAPY: Sodium channel blockers (carbamazepine, oxcarbazepine, high-dose phenytoin, lacosamide) are first-line targeted therapies for… | 34431999 |
| **Tier 1A** | — | KRE-272 | ***ALDH7A1*** | p.Arg110Ter | LoF | 10 | Pyridoxine-Dependent Epilepsy (PDE-ALDH7A… | Lifelong pharmacologic pyridoxine (vitamin B6; 100 mg IV acutely followed by 15–30 mg/kg/day orally) for immediate seizure control PLUS adjunct… | 30043187 |
| **Tier 1A** | — | KRE-172 | ***BTD*** | p.Arg538Cys | LoF | 10 | Profound Biotinidase Deficiency (Late-Ons… | PRECISION METABOLIC THERAPY: Lifelong oral free biotin (5–20 mg/day) completely prevents neurological injury when started via newborn screening… | 9099842 |
| **Tier 1A** | — | KRE-124 | ***GAMT*** | p.Trp20Ser | LoF | 10 | CCDS2 (Guanidinoacetate Methyltransferase… | PRECISION METABOLIC THERAPY: High-dose oral creatine monohydrate (400–800 mg/kg/day) to replenish brain creatine PLUS ornithine supplementation… | 17336114 |
| **Tier 1A** | — | KRE-005 | ***SCN2A*** | p.Arg1882Gln | GoF | 10 | DEE11 (Early-Onset Neonatal Epileptic Enc… | Early-onset (<3 mo) GoF SCN2A responds favorably to sodium channel blockers (high-dose phenytoin, carbamazepine, oxcarbazepine, lacosamide). | 28379373 |
| **Tier 1A** | Avoid VPA | KRE-271 | ***SLC2A1*** | p.Arg126Cys | Haploinsuff. | 10 | GLUT1 Deficiency Syndrome 1 (De Vivo Dise… | Ketogenic diet therapy (classic 4:1 or 3:1 ketogenic diet or modified Atkins diet) is the definitive first-line metabolic precision therapy, sup… | 20129935 |
| **Tier 1A** | — | KRE-298 | ***TSC1*** | p.Arg692Ter | LoF | 10 | Tuberous Sclerosis Complex Type 1 (TSC1) | Vigabatrin is first-line precision therapy for TSC-associated infantile spasms (and preventive pre-symptomatic EEG-guided use); everolimus (mTOR… | 11112665 |
| **Tier 1A** | — | KRE-049 | ***CDKL5*** | p.Arg178Trp | LoF | 8 | CDKL5 Deficiency Disorder (CDD / DEE2) | Ganaxolone (neuroactive steroid GABAA positive allosteric modulator) is FDA/EMA-approved specifically for CDD-associated seizures; ketogenic die… | 18790821 |
| **Tier 1A** | — | KRE-273 | ***PNPO*** | p.Arg95Cys | LoF | 8 | Pyridox(am)ine 5'-Phosphate Oxidase (PNPO… | Lifelong oral pyridoxal 5'-phosphate (PLP, 30–60 mg/kg/day divided every 4–6 hours) is life-saving and directly bypasses the enzymatic block; mo… | 24645144 |
| **Tier 1A** | — | KRE-004 | ***SCN1A*** | p.Thr226Met | GoF | 8 | Early Infantile SCN1A Encephalopathy (DEE… | Distinct from Dravet LoF: mechanistic gain-of-function may respond to cautious sodium channel blocker trials (e.g., carbamazepine, phenytoin) un… | 28794285 |
| **Tier 1A** | Avoid SCB | KRE-149 | ***SCN1A*** | p.Arg101Gln | LoF | 7 | Dravet Syndrome (DEE6A / Recurrent N-Term… | Contraindicated: sodium channel blockers (carbamazepine, oxcarbazepine, phenytoin, lamotrigine). First-line: valproate and clobazam; targeted ad… | 38410936 |
| **Tier 1A** | — | KRE-247 | ***CDKL5*** | p.Arg134Ter | LoF | 6 | CDKL5 Deficiency Disorder (CDD / Developm… | FDA-approved ganaxolone (neuroactive steroid GABAA positive allosteric modulator specifically approved for CDKL5 deficiency disorder); broad-spe… | 33047306 |
| **Tier 1A** | — | KRE-050 | ***CDKL5*** | p.Arg59Ter | LoF | 5 | CDKL5 Deficiency Disorder (CDD / DEE2) | Ganaxolone (approved targeted therapy for CDD); vigabatrin/ketogenic diet/valproate frequently utilized with careful monitoring for honeymoon pe… | 22871751 |
| **Tier 1A** | — | KRE-244 | ***FGF13*** | p.Arg11Cys | GoF | 5 | Developmental and Epileptic Encephalopath… | Mechanistic sodium channel blockers (phenytoin, carbamazepine, oxcarbazepine, lacosamide, lamotrigine) are strongly rationalized to counteract N… | 33245860 |
| **Tier 1A** | — | KRE-248 | ***GNAO1*** | p.Glu246Lys | Mixed LoF/GoF | 5 | GNAO1 Encephalopathy (DEE17 / Neurodevelo… | Dual management of epilepsy (topiramate, levetiracetam, clobazam, vigabatrin/ACTH for spasms) and life-threatening hyperkinetic/dystonic storms… | 30682224 |
| **Tier 1A** | — | KRE-139 | ***KCNA1*** | p.Thr226Arg | Dom.-Neg. | 5 | Episodic Ataxia Type 1 (EA1) with Comorbi… | Acetazolamide (carbonic anhydrase inhibitor) or sodium channel blockers (carbamazepine, phenytoin, lamotrigine) attenuate both episodic ataxia a… | 10355668 |
| **Tier 1A** | — | KRE-218 | ***SCN2A*** | p.Val261Met | GoF | 5 | Self-Limited (Benign) Familial Neonatal-I… | Sodium channel blockers (oxcarbazepine, carbamazepine, phenytoin, lacosamide) are highly effective first-line precision therapy for early-onset… | 28379373 |
| **Tier 1A** | Drug Caution | KRE-153 | ***SCN8A*** | p.Arg1617Gln | GoF | 5 | DEE13 (Recurrent SCN8A Developmental and… | PRECISION THERAPY: High-dose sodium channel blockers (oxcarbazepine, carbamazepine, phenytoin, lacosamide, cenobamate) directly suppress Nav1.6… | 26900580 |
| **Tier 1A** | Drug Caution | KRE-035 | ***SLC2A1*** | p.Arg126His | LoF | 5 | GLUT1 Deficiency Syndrome 1 (De Vivo Dise… | Ketogenic diet is the gold-standard precision metabolic therapy (provides ketone bodies as an alternative brain fuel, often achieving rapid seiz… | 15622525 |
| **Tier 1A** | — | KRE-121 | ***CAD*** | p.Met33Arg | LoF | 4 | DEE50 (CAD Deficiency / Uridine-Responsiv… | PRECISION METABOLIC THERAPY: Oral uridine or uridine monophosphate (UMP, 100 mg/kg/day) bypasses the de novo synthesis block via the pyrimidine… | 32820308 |
| **Tier 1A** | — | KRE-181 | ***GNAO1*** | p.Arg209His | Mixed LoF/GoF | 4 | NEDIM / GNAO1-Related Neurodevelopmental… | Early bilateral globus pallidus internus deep brain stimulation (GPi-DBS) is the most effective life-saving intervention for refractory dyskinet… | 37142469 |
| **Tier 1A** | — | KRE-009 | ***SCN8A*** | p.Arg1872Trp | GoF | 4 | DEE13 (Severe Early-Onset SCN8A Encephalo… | Sodium channel blockers (phenytoin, carbamazepine, oxcarbazepine) often reduce seizure burden substantially in GoF SCN8A DEE13. | 25568300 |
| **Tier 1A** | — | KRE-171 | ***MOCS1*** | p.Arg319Gln | LoF | 3 | MoCD Type A (Molybdenum Cofactor Deficien… | PRECISION METABOLIC THERAPY: Daily intravenous fosdenopterin (Nulibry; synthetic cPMP substrate replacement, FDA-approved 2021) bypasses the MOC… | 9731530 |
| **Tier 1A** | Avoid SCB | KRE-217 | ***SCN1A*** | p.Arg1407Ter | Haploinsuff. | 3 | Dravet Syndrome (Severe Myoclonic Epileps… | STRICTLY AVOID sodium channel blockers (carbamazepine, oxcarbazepine, lamotrigine, phenytoin), which exacerbate seizures; first-line precision r… | 11940708 |
| **Tier 1A** | — | KRE-151 | ***SCN2A*** | p.Arg1319Gln | GoF | 3 | Self-Limited Familial Neonatal-Infantile… | Low-dose sodium channel blockers (carbamazepine, oxcarbazepine, phenytoin) achieve rapid neonatal/infantile seizure control; seizures typically… | 15048894 |
| **Tier 1A** | — | KRE-256 | ***BCKDK*** | p.Arg156Ter | LoF | 2 | Branched-Chain Ketoacid Dehydrogenase Kin… | High-protein diet combined with targeted oral branched-chain amino acid (BCAA: leucine, isoleucine, valine) supplementation normalizes plasma BC… | 22956686 |
| **Tier 1A** | — | KRE-106 | ***FGF12*** | p.Arg114His | GoF | 2 | DEE47 (FGF12 Early-Onset Epileptic Enceph… | PRECISION THERAPY: Sodium channel blockers (phenytoin, carbamazepine, oxcarbazepine, lamotrigine, lacosamide) directly counteract the Nav1.2/Nav… | 27164707 |
| **Tier 1A** | — | KRE-122 | ***FOLR1*** | p.Gln118Ter | LoF | 2 | NCFTD (Cerebral Folate Transport Deficien… | PRECISION METABOLIC THERAPY: High-dose oral or intravenous folinic acid (leucovorin, 2–5 mg/kg/day; NOT folic acid, which competes at reduced fo… | 19732866 |
| **Tier 1A** | — | KRE-208 | ***KCNJ11*** | p.Val59Gly | GoF | 2 | DEND Syndrome (Developmental Delay, Epile… | High-dose oral sulfonylureas (glibenclamide/glyburide) bind SUR1 to close mutant K_ATP channels ATP-independently; achieves insulin independence… | 15115830 |
| **Tier 1A** | — | KRE-120 | ***PLPBP*** | p.Arg241Gln | LoF | 2 | EPVB6D (PLPBP / PROSC Vitamin B6-Dependen… | PRECISION METABOLIC THERAPY: Lifelong oral pyridoxine (vitamin B6, 15–30 mg/kg/day) or pyridoxal 5'-phosphate (PLP, 30–50 mg/kg/day) immediately… | 27912044 |
| **Tier 1A** | — | KRE-083 | ***PNPO*** | p.Arg229Trp | LoF | 2 | Pyridoxal 5′-Phosphate-Dependent Neonatal… | Lifelong oral pyridoxal 5′-phosphate (PLP, 30–60 mg/kg/day in divided doses) is life-saving precision therapy; standard pyridoxine (vitamin B6)… | 15800318 |
| **Tier 1A** | Avoid SCB | KRE-003 | ***SCN1A*** | p.Arg1525Ter | Haploinsuff. | 2 | Dravet Syndrome (DEE6A / SMEI) | Contraindicated: Na+ channel blockers (carbamazepine, phenytoin, lamotrigine, oxcarbazepine). First-line: valproate, clobazam; targeted add-ons… | 11349156 |
| **Tier 1A** | — | KRE-091 | ***SCN3A*** | p.Ile875Thr | GoF | 2 | DEE62 (SCN3A Early Infantile Epileptic En… | Sodium channel blockers (lacosamide, phenytoin, carbamazepine, oxcarbazepine) target persistent Nav1.3 current in GoF variants; however, structu… | 29466837 |
| **Tier 1A** | — | KRE-209 | ***ABCC8*** | p.Phe132Leu | GoF | 1 | ABCC8-Related DEND Syndrome (Developmenta… | Oral sulfonylureas (glibenclamide/glyburide) directly bind SUR1 to force K_ATP channel closure, enabling transition off insulin and improving se… | 16613899 |
| **Tier 1A** | — | KRE-179 | ***CDKL5*** | p.Arg559Ter | LoF | 1 | CDKL5 Deficiency Disorder (CDD / DEE2) | Ganaxolone (FDA/EMA-approved neuroactive steroid GABAA positive allosteric modulator specifically indicated for CDKL5 deficiency disorder), keto… | 25657822 |
| **Tier 1A** | — | KRE-268 | ***GOT2*** | p.Arg337Gly | LoF | 1 | Developmental and Epileptic Encephalopath… | Targeted oral combination therapy with high-dose pyridoxine (vitamin B6, cofactor for residual GOT2) PLUS L-serine supplementation (bypasses sec… | 31422819 |
| **Tier 1A** | Avoid SCB | KRE-150 | ***SCN1A*** | p.Arg1648Cys | Mixed LoF/GoF | 1 | Dravet Syndrome (DEE6A / Severe Early-Ons… | Contraindicated: classic sodium channel blockers (carbamazepine, phenytoin, lamotrigine). Standard Dravet precision protocol: valproate, clobaza… | 15263074 |
| **Tier 1A** | Drug Caution | KRE-152 | ***SCN2A*** | p.Glu1211Lys | Mixed LoF/GoF | 1 | Infantile Epileptic Spasms Syndrome (West… | Hormonal therapy (ACTH/prednisolone) and vigabatrin for infantile spasms; broad-spectrum non-SCB regimens (valproate, levetiracetam, clobazam, k… | 19786696 |
| **Tier 1A** | Drug Caution | KRE-008 | ***SCN8A*** | p.Asn1768Asp | GoF | 1 | DEE13 (SCN8A Epileptic Encephalopathy) &… | High-dose sodium channel blockers (oxcarbazepine, carbamazepine, phenytoin, lacosamide, cenobamate) are first-line targeted agents; avoid leveti… | 22365152 |
| **Tier 1A** | — | KRE-036 | ***SLC2A1*** | p.Arg333Trp | LoF | 1 | GLUT1 Deficiency Syndrome 1 (Classic Infa… | Early initiation of classical or modified Atkins ketogenic diet is first-line precision therapy and dramatically reduces seizures and paroxysmal… | 20129935 |
| **Tier 1A** | Drug Caution | KRE-202 | ***SLC2A1*** | p.Thr310Ile | LoF | 1 | GLUT1 Deficiency Syndrome 1 (De Vivo Dise… | Ketogenic diet or modified Atkins diet is first-line precision metabolic therapy (bypasses GLUT1 by supplying ketone bodies directly to brain en… | 13129919 |
| **Tier 1B** | Avoid VPA | KRE-173 | ***PDHA1*** | p.Arg263Gly | LoF | 68 | PDHD (X-Linked Pyruvate Dehydrogenase E1… | PRECISION METABOLIC THERAPY: Ketogenic diet (classic 3:1–4:1) is first-line disease-modifying therapy—providing ketone bodies that enter the TCA… | 41239557 |
| **Tier 1B** | — | KRE-062 | ***ATP1A3*** | p.Asp801Asn | LoF | 36 | Alternating Hemiplegia of Childhood (AHC)… | Flunarizine (calcium-channel blocker) reduces duration and frequency of hemiplegic attacks; benzodiazepines/topiramate/levetiracetam for epilept… | 22842232 |
| **Tier 1B** | Avoid SCB, Avoid VPA | KRE-116 | ***TPP1*** | p.Arg208Ter | LoF | 32 | CLN2 Disease (Classic Late-Infantile Neur… | FDA/EMA-APPROVED PRECISION THERAPY: Intracerebroventricular (ICV) recombinant human TPP1 enzyme replacement therapy (cerliponase alfa / Brineura… | 10330339 |
| **Tier 1B** | — | KRE-297 | ***MTOR*** | p.Glu1799Lys | GoF | 30 | Smith-Kingsmore Syndrome (SKS / MINDS) | Targeted mTORC1 inhibition with rapamycin/sirolimus or everolimus is actively evaluated for refractory seizures and neurobehavioral symptoms; st… | 34032352 |
| **Tier 1B** | — | KRE-201 | ***PCDH19*** | p.Tyr366Leufs*10 | LoF | 30 | DEE9 (PCDH19 Girls-Clustering Epilepsy /… | Clobazam and potassium bromide show the highest chronic efficacy; short pulse corticosteroids (IV methylprednisolone or oral prednisolone) rapid… | 18469813 |
| **Tier 1B** | Avoid SCB | KRE-084 | ***EPM2A*** | p.Arg241Ter | LoF | 25 | Lafora Disease (Progressive Myoclonus Epi… | Antimyoclonic ASMs (valproate, levetiracetam, perampanel, clonazepam, zonisamide) and ketogenic diet/metformin (investigational); strictly avoid… | 9771710 |
| **Tier 1B** | — | KRE-014 | ***KCNT1*** | p.Arg428Gln | GoF | 21 | Epilepsy of Infancy with Migrating Focal… | Highly pharmacoresistant; ketogenic diet and potassium bromide show partial benefit. Off-label quinidine (KCNT1 blocker) produced dramatic seizu… | 23086389 |
| **Tier 1B** | — | KRE-038 | ***STXBP1*** | p.Arg406His | LoF | 20 | DEE4 (Ohtahara Syndrome / STXBP1 Encephal… | Levetiracetam (SV2A synaptic vesicle modulator), valproate, clobazam, and ketogenic diet are frequently used; chemical chaperone 4-phenylbutyrat… | 18469812 |
| **Tier 1B** | — | KRE-063 | ***ATP1A3*** | p.Glu815Lys | LoF | 19 | Severe Alternating Hemiplegia of Childhoo… | Flunarizine prophylaxis plus aggressive early status epilepticus protocols (benzodiazepines, levetiracetam, topiramate, ketogenic diet); cardiac… | 22842232 |
| **Tier 1B** | — | KRE-177 | ***STXBP1*** | p.Arg292His | LoF | 18 | DEE4 (STXBP1-Related Developmental and Ep… | Levetiracetam (SV2A synaptic vesicle modulator), clobazam, valproate, vigabatrin/ACTH (for spasms), and ketogenic diet; oral 4-phenylbutyrate (c… | 35190816 |
| **Tier 1B** | Drug Caution | KRE-214 | ***CACNA1C*** | p.Gly406Arg | GoF | 17 | Timothy Syndrome Type 1 (Long QT Syndrome… | Avoid QT-prolonging medications; beta-blockers (propranolol/nadolol) and mexiletine/ranolazine for lethal arrhythmia prevention, with L-type Ca2… | 15479639 |
| **Tier 1B** | — | KRE-257 | ***PIGV*** | p.Ala341Glu | LoF | 17 | Hyperphosphatasia with Impaired Intellect… | Empirical trial of pyridoxine (vitamin B6) — GPI-anchored tissue-nonspecific alkaline phosphatase (TNAP) is required to dephosphorylate PLP for… | 20802478 |
| **Tier 1B** | — | KRE-205 | ***TRPM3*** | p.Val1002Met | GoF | 16 | TRPM3-Related Developmental and Epileptic… | Primidone (direct TRPM3 channel antagonist) demonstrated marked reduction in seizure burden and improved neurobehavioral alertness in TRPM3 GoF… | 31278385 |
| **Tier 1B** | Avoid SCB | KRE-275 | ***NHLRC1*** | p.Asp146Asn | LoF | 15 | Lafora Progressive Myoclonus Epilepsy — L… | Antimyoclonic therapy with perampanel, valproate, levetiracetam, clonazepam, or zonisamide plus metformin (orphan-designated AMPK activator); st… | 25524056 |
| **Tier 1B** | — | KRE-057 | ***KCNMA1*** | p.Asp434Gly | GoF | 13 | Generalized Epilepsy and Paroxysmal Nonki… | Ethosuximide or valproate for absence/generalized seizures; acetazolamide, benzodiazepines, or psychostimulants (lisdexamfetamine reported in KC… | 15965478 |
| **Tier 1B** | — | KRE-176 | ***PIK3R2*** | p.Gly373Arg | GoF | 13 | MPPH1 (Megalencephaly-Polymicrogyria-Poly… | Standard focal and broad-spectrum ASMs (oxcarbazepine, levetiracetam, valproate, clobazam); neurosurgical ventriculoperitoneal shunting/ETV for… | 22729224 |
| **Tier 1B** | Avoid VPA | KRE-253 | ***AMT*** | p.Arg320His | LoF | 12 | Nonketotic Hyperglycinemia (Glycine Encep… | Sodium benzoate (glycine conjugation and urinary excretion) combined with NMDA receptor antagonists (dextromethorphan or ketamine) to reduce gly… | 27362913 |
| **Tier 1B** | Drug Caution | KRE-064 | ***ATP1A2*** | p.Leu764Pro | LoF | 12 | Familial Hemiplegic Migraine Type 2 (FHM2… | Topiramate, valproate, acetazolamide, or flunarizine for dual migraine-seizure prophylaxis; avoid vasoconstrictive triptans/ergots during hemipl… | 12539047 |
| **Tier 1B** | Avoid SCB | KRE-274 | ***EPM2A*** | p.Gly279Ser | LoF | 12 | Lafora Progressive Myoclonus Epilepsy (EP… | Antimyoclonic ASM combinations (perampanel, valproate, levetiracetam, clonazepam, zonisamide, brivaracetam) plus metformin (AMPK activator with… | 12019207 |
| **Tier 1B** | Avoid VPA | KRE-170 | ***GLDC*** | p.Ser564Ile | LoF | 10 | Classic Nonketotic Hyperglycinemia (NKH /… | PRECISION METABOLIC THERAPY: High-dose oral sodium benzoate (250–750 mg/kg/day) lowers plasma/CSF glycine via hippurate conjugation and excretio… | 1634607 |
| **Tier 1B** | Drug Caution | KRE-228 | ***SLC6A1*** | p.Val342Met | LoF | 10 | SLC6A1-Related Myoclonic-Atonic Epilepsy… | Valproate, ethosuximide, lamotrigine, and ketogenic diet are most effective; AVOID tiagabine (direct GAT-1 inhibitor) and vigabatrin which worse… | 29315614 |
| **Tier 1B** | — | KRE-016 | ***KCNA2*** | p.Arg297Gln | GoF | 7 | DEE32 (KCNA2 Gain-of-Function Encephalopa… | 4-Aminopyridine (4-AP, Kv1 channel blocker) demonstrated meaningful clinical improvement in seizures, gait/ataxia, and speech in multicenter GoF… | 25751627 |
| **Tier 1B** | — | KRE-156 | ***KCNQ2*** | p.Ala294Val | Dom.-Neg. | 7 | DEE7 (Recurrent S6 Pore-Helix KCNQ2 Epile… | PRECISION THERAPY: Sodium channel blockers (carbamazepine, oxcarbazepine, phenytoin) are first-line neonatal therapy; investigational Kv7 opener… | 26007637 |
| **Tier 1B** | — | KRE-015 | ***KCNT1*** | p.Arg474His | GoF | 7 | Epilepsy of Infancy with Migrating Focal… | Ketogenic diet, potassium bromide, or clobazam; quinidine trials show mutation- and age-dependent response with mandatory cardiac QTc surveillan… | 23086389 |
| **Tier 1B** | Avoid SCB | KRE-115 | ***NHLRC1*** | p.Pro69Ala | LoF | 7 | EPM2B (Lafora Progressive Myoclonus Epile… | Anti-myoclonic ASMs (valproate, levetiracetam, perampanel, clonazepam, zonisamide, brivaracetam) plus metformin (AMPK activator showing disease… | 12958597 |
| **Tier 1B** | Drug Caution | KRE-212 | ***SLC6A8*** | p.Phe408del | LoF | 7 | X-Linked Cerebral Creatine Transporter De… | Oral creatine monohydrate +/- L-arginine and L-glycine supplementation is generally ineffective in hemizygous males due to absent blood-brain ba… | 23644449 |
| **Tier 1B** | — | KRE-296 | ***DEPDC5*** | p.Arg239Ter | Haploinsuff. | 6 | Familial Focal Epilepsy with Variable Foc… | Early presurgical evaluation for FCD lesionectomy (high surgical cure rate in MRI-positive FCD); standard focal sodium-channel ASMs (oxcarbazepi… | 25623524 |
| **Tier 1B** | — | KRE-017 | ***KCNA2*** | p.Pro405Leu | Dom.-Neg. | 5 | DEE32 (KCNA2 Loss-of-Function Focal / Sle… | Contraindicated: 4-aminopyridine (worsens LoF). Broad-spectrum ASMs (valproate, clobazam, levetiracetam) and DEE-SWAS protocols where sleep-acti… | 25751627 |
| **Tier 1B** | — | KRE-158 | ***KCNT1*** | p.Arg928Cys | GoF | 5 | ENFL5 / Severe Autosomal Dominant Sleep-R… | Often resistant to standard carbamazepine monotherapy compared with nAChR-related SHE; consider clobazam, levetiracetam, valproate, topiramate… | 23086396 |
| **Tier 1B** | — | KRE-221 | ***KCNT1*** | p.Ala934Thr | GoF | 5 | Epilepsy of Infancy with Migrating Focal… | Quinidine (off-label KCNT1 channel blocker) reduces mutant current in vitro with variable clinical efficacy (often limited by QTc prolongation a… | 29196579 |
| **Tier 1B** | — | KRE-249 | ***PCDH19*** | p.Asn557Lys | LoF | 4 | PCDH19 Girls Clustering Epilepsy (Develop… | Clobazam and bromide (highest responder rates for cluster prophylaxis), aggressive acute cluster termination with intravenous/oral benzodiazepin… | 21053371 |
| **Tier 1B** | — | KRE-165 | ***PIGT*** | p.Thr183Pro | LoF | 4 | MCAHS3 (Multiple Congenital Anomalies-Hyp… | Empirical pyridoxine (vitamin B6) trial is warranted because GPI-anchor deficiency disrupts cell-surface alkaline phosphatase needed for CNS PLP… | 23636107 |
| **Tier 1B** | — | KRE-079 | ***PIK3CA*** | p.Glu545Lys | GoF | 4 | Hemimegalencephaly (HME) / PIK3CA-Related… | Early functional hemispherotomy is the definitive surgical intervention for catastrophic HME epilepsy; alpelisib (selective PI3K-alpha inhibitor… | 22729223 |
| **Tier 1B** | — | KRE-245 | ***STXBP1*** | p.Arg406Cys | Dom.-Neg. | 4 | STXBP1 Encephalopathy / Developmental and… | Levetiracetam, valproate, clobazam, vigabatrin/ACTH (for spasms), and ketogenic diet; chemical chaperone 4-phenylbutyrate (4-PBA) under clinical… | 35190816 |
| **Tier 1B** | — | KRE-021 | ***CACNA1A*** | p.Ser218Leu | GoF | 3 | Familial Hemiplegic Migraine 1 with Seizu… | Head-trauma precautions; acetazolamide, verapamil, or topiramate for prophylaxis; rapid corticosteroid/hyperosmolar protocols if post-traumatic… | 11409427 |
| **Tier 1B** | — | KRE-045 | ***DEPDC5*** | p.Arg487Ter | Haploinsuff. | 3 | Familial Focal Epilepsy with Variable Foc… | Sodium channel blockers (carbamazepine, oxcarbazepine, lacosamide) for focal seizures; epilepsy surgery highly effective for MRI-visible FCD; mT… | 23542697 |
| **Tier 1B** | — | KRE-182 | ***DEPDC5*** | p.Arg843Ter | Haploinsuff. | 3 | FFEVF1 / GATOR1-Related Focal Epilepsy &… | Sodium channel blockers (carbamazepine, oxcarbazepine, lacosamide, cenobamate) for focal and nocturnal hypermotor seizures; presurgical MRI/PET… | 30093711 |
| **Tier 1B** | — | KRE-235 | ***DYNC1H1*** | p.Arg1962Cys | Dom.-Neg. | 3 | Cortical Dysplasia, Complex, with Other B… | Broad-spectrum ASMs for focal and epileptic spasms (vigabatrin/ACTH for infantile spasms; levetiracetam, valproate, topiramate, ketogenic diet f… | 23603762 |
| **Tier 1B** | — | KRE-225 | ***GABRA1*** | p.Arg112Gln | LoF | 3 | GABRA1-Related Developmental and Epilepti… | GABAergic-enhancing ASMs (valproate, clobazam, stiripentol, vigabatrin for spasms, phenobarbital) are preferred; caution with sodium channel blo… | 27521439 |
| **Tier 1B** | Drug Caution | KRE-146 | ***GABRD*** | p.Thr291Ile | GoF | 3 | GABRD Gain-of-Function Generalized / Abse… | Ethosuximide, valproate, or lamotrigine for generalized/absence seizures; AVOID GABA-enhancing agents that amplify extrasynaptic tonic inhibitio… | 34633442 |
| **Tier 1B** | Avoid SCB | KRE-226 | ***GABRG2*** | p.Gln390Ter | Dom.-Neg. | 3 | GEFS+ Spectrum and Dravet Syndrome (Sever… | GABAergic potentiators (valproate, clobazam, stiripentol) and fever prophylaxis; avoid sodium channel blockers in Dravet-like phenotypes; chemic… | 11748509 |
| **Tier 1B** | — | KRE-210 | ***GRIA1*** | p.Ala636Thr | GoF | 3 | GRIA1-Related Neurodevelopmental Disorder… | Perampanel (selective non-competitive AMPA receptor antagonist) directly counteracts GluA1 gain-of-function hyperactivity and has demonstrated s… | 35675825 |
| **Tier 1B** | Drug Caution | KRE-220 | ***KCNQ2*** | p.Arg201His | GoF | 3 | KCNQ2 Gain-of-Function Neonatal Encephalo… | AVOID Kv7 openers (retigabine/ezogabine) which worsen GoF; do not overtreat nonepileptic startle myoclonus with escalating ASMs without video-EE… | 28139826 |
| **Tier 1B** | Avoid VPA | KRE-267 | ***MDH2*** | p.Pro133Leu | LoF | 3 | Developmental and Epileptic Encephalopath… | Ketogenic diet (provides alternative acetyl-CoA/ketone body fuel bypassing impaired glycolysis-to-TCA NADH shuttling; reported to reduce seizure… | 27989324 |
| **Tier 1B** | — | KRE-260 | ***PGAP3*** | p.Gly92Asp | LoF | 3 | Hyperphosphatasia with Impaired Intellect… | Broad-spectrum ASMs (valproate, levetiracetam, clobazam) for myoclonic/tonic-clonic seizures; consider empirical pyridoxine trial given hyperpho… | 24439297 |
| **Tier 1B** | — | KRE-286 | ***PTEN*** | p.Arg130Gln | LoF | 3 | PTEN Hamartoma Tumor Syndrome (PHTS) with… | Early surgical resection evaluation for focal cortical dysplasia; mTORC1 inhibitors (sirolimus/everolimus) investigational for refractory mTORop… | 22327138 |
| **Tier 1B** | — | KRE-178 | ***STXBP1*** | p.Arg551Cys | LoF | 3 | DEE4 (STXBP1-Related Developmental and Ep… | Levetiracetam, valproate, clobazam, vigabatrin/ACTH for infantile spasms, and ketogenic diet; 4-phenylbutyrate chemical chaperone therapy is und… | 35190816 |
| **Tier 1B** | — | KRE-254 | ***SUOX*** | p.Arg217Gln | LoF | 3 | Isolated Sulfite Oxidase Deficiency (ISOD) | Low-protein diet restricted in sulfur-containing amino acids (methionine and cysteine) may attenuate progression in milder/late-onset ISOD; supp… | 9600976 |
| **Tier 1B** | — | KRE-131 | ***ALG13*** | p.Asn107Ser | LoF | 2 | DEE36 / ALG13-CDG (X-Linked Infantile Spa… | ACTH/prednisolone and vigabatrin for infantile spasms; ketogenic diet, valproate, and clobazam; oral D-galactose supplementation has been explor… | 23934111 |
| **Tier 1B** | — | KRE-020 | ***CACNA1A*** | p.Ala713Thr | GoF | 2 | DEE42 (CACNA1A Early-Onset Epileptic Ence… | Broad-spectrum ASMs (levetiracetam, valproate, topiramate, lamotrigine); acetazolamide or flunarizine may help paroxysmal ataxia/hemiplegic migr… | 27476654 |
| **Tier 1B** | — | KRE-224 | ***CACNA1A*** | p.Arg1349Gln | GoF | 2 | CACNA1A-Related Developmental and Epilept… | Prompt emergency corticosteroid/mannitol protocol for trauma- or fever-triggered severe hemiplegic/cerebral edema episodes; lamotrigine, levetir… | 27476654 |
| **Tier 1B** | Drug Caution | KRE-159 | ***GRIN2A*** | p.Arg518His | Dom.-Neg. | 2 | Epilepsy-Aphasia Spectrum (Landau-Kleffne… | Avoid NMDA antagonists (memantine) in functionally confirmed LoF/dominant-negative GRIN2A variants; treat sleep-activated spikes (CSWS/LKS) with… | 23933820 |
| **Tier 1B** | — | KRE-227 | ***GRIN2B*** | p.Arg540His | GoF | 2 | GRIN2B-Related Neurodevelopmental Disorde… | Memantine (uncompetitive NMDA receptor open-channel blocker) evaluated as precision therapy for functionally confirmed GRIN2B gain-of-function v… | 24339402 |
| **Tier 1B** | — | KRE-098 | ***GRIN2D*** | p.Val667Ile | GoF | 2 | DEE46 (GRIN2D Developmental and Epileptic… | PRECISION THERAPY: Uncompetitive NMDA receptor channel blockers — oral memantine (and ketamine/magnesium for refractory status epilepticus) — di… | 27616483 |
| **Tier 1B** | — | KRE-155 | ***KCNQ2*** | p.Thr274Met | Dom.-Neg. | 2 | DEE7 (Classic Pore-Loop KCNQ2 Epileptic E… | PRECISION THERAPY: Sodium channel blockers (carbamazepine, oxcarbazepine, phenytoin) are first-line precision agents in neonatal KCNQ2-DEE; sele… | 27602407 |
| **Tier 1B** | — | KRE-157 | ***KCNT1*** | p.Gly288Ser | GoF | 2 | Epilepsy of Infancy with Migrating Focal… | Ketogenic diet, potassium bromide, and clobazam offer the most consistent partial seizure reduction; off-label quinidine (KCNT1 blocker) has var… | 24029078 |
| **Tier 1B** | Drug Caution | KRE-255 | ***MOCS2*** | p.Glu168Lys | LoF | 2 | Molybdenum Cofactor Deficiency Type B (Mo… | Supportive ASM management and sulfur-amino-acid restricted diet in attenuated cases; critically, fosdenopterin (synthetic cPMP, FDA-approved for… | 10053004 |
| **Tier 1B** | — | KRE-048 | ***MTOR*** | p.Ser2215Phe | GoF | 2 | Focal Cortical Dysplasia Type II (Intract… | Focal surgical resection of the dysplastic lesion often yields seizure freedom; mTORC1 inhibitors (rapamycin / everolimus) target the underlying… | 25799227 |
| **Tier 1B** | — | KRE-043 | ***PCDH19*** | p.Asn340Ser | LoF | 2 | DEE9 (PCDH19 Girls-Clustering Epilepsy) | Clobazam, potassium bromide, and corticosteroids (pulse methylprednisolone during acute seizure clusters) are among the most effective intervent… | 19214208 |
| **Tier 1B** | — | KRE-123 | ***PIGA*** | p.Arg412Ter | LoF | 2 | MCAHS2 (Multiple Congenital Anomalies-Hyp… | Pyridoxine (vitamin B6) trial is recommended because GPI-anchor loss disrupts cell-surface alkaline phosphatase needed to dephosphorylate PLP fo… | 22305531 |
| **Tier 1B** | — | KRE-258 | ***PIGO*** | p.Leu957Phe | LoF | 2 | Hyperphosphatasia with Impaired Intellect… | Trial of high-dose pyridoxine (vitamin B6) to bypass impaired TNAP-mediated PLP transport across the blood-brain barrier, which has shown dramat… | 22683086 |
| **Tier 1B** | Avoid VPA | KRE-270 | ***RARS2*** | p.Arg469His | LoF | 2 | Pontocerebellar Hypoplasia Type 6 (PCH6 /… | Mitochondrial supportive cocktail (coenzyme Q10, riboflavin, L-carnitine), non-valproate broad-spectrum ASMs (levetiracetam, phenobarbital, benz… | 22569581 |
| **Tier 1B** | — | KRE-113 | ***SLC12A5*** | p.Leu311His | LoF | 2 | DEE34 (Epilepsy of Infancy with Migrating… | Potassium bromide, levetiracetam, stiripentol, clobazam, and ketogenic diet; NKCC1 inhibitor bumetanide and KCC2 activators are mechanistically… | 26333769 |
| **Tier 1B** | — | KRE-065 | ***SLC13A5*** | p.Gly219Arg | LoF | 2 | DEE25 (SLC13A5 Citrate Transporter Epilep… | Acetazolamide, GABAergic ASMs (phenobarbital, valproate, clobazam), and sodium channel blockers (carbamazepine, phenytoin) show favorable respon… | 24954899 |
| **Tier 1B** | — | KRE-066 | ***SLC13A5*** | p.Thr227Met | LoF | 2 | DEE25 (SLC13A5 Citrate Transporter Epilep… | GABA-enhancing ASMs (clobazam, valproate, phenobarbital), acetazolamide, and lamotrigine/carbamazepine; fever management prevents status epilept… | 24954899 |
| **Tier 1B** | — | KRE-125 | ***AKT3*** | p.Glu17Lys | GoF | 1 | Hemimegalencephaly (Brain-Somatic PI3K–AK… | Early functional hemispherotomy is the definitive curative surgery for catastrophic hemimegalencephaly epilepsy; pan-AKT/mTORC1 inhibitors (ever… | 22500628 |
| **Tier 1B** | — | KRE-215 | ***CACNA1D*** | p.Gly403Asp | GoF | 1 | PASNA Syndrome (Primary Aldosteronism, Se… | Dihydropyridine L-type Ca2+ channel blockers (amlodipine, nifedipine, or higher-affinity Cav1.3 blocker isradipine) combined with mineralocortic… | 23913001 |
| **Tier 1B** | — | KRE-099 | ***GRIA2*** | p.Ala643Val | GoF | 1 | NEDLIB / GRIA2 Gain-of-Function Developme… | PRECISION THERAPY: Perampanel (non-competitive AMPA receptor negative allosteric modulator) completely inhibits mutant GluA2 A643V currents in v… | 36161652 |
| **Tier 1B** | Drug Caution | KRE-191 | ***GRIA3*** | p.Gly833Arg | LoF | 1 | GRIA3-Related X-Linked Intellectual Devel… | Functional stratification (LoF vs GoF) guides therapy: avoid AMPA antagonists (perampanel) in LoF GRIA3 alleles; manage myoclonic/generalized se… | 17989220 |
| **Tier 1B** | — | KRE-211 | ***GRIA4*** | p.Ala644Val | GoF | 1 | GRIA4-Related Neurodevelopmental Disorder… | Perampanel (selective non-competitive AMPA receptor antagonist) is a mechanistically targeted therapeutic option for GRIA4 SYTANLAAF-motif gain… | 29220673 |
| **Tier 1B** | — | KRE-026 | ***GRIN2A*** | p.Asn615Lys | GoF | 1 | Early-Onset Epileptic Encephalopathy (GRI… | NMDA open-channel blockers (memantine, dextromethorphan) have been explored as targeted therapy in GoF GRIN2A variants after functional confirma… | 20890276 |
| **Tier 1B** | — | KRE-027 | ***GRIN2A*** | p.Leu812Met | GoF | 1 | Early-Onset Epileptic Encephalopathy (GRI… | Landmark precision-medicine case: adjunctive memantine (NMDA channel blocker) significantly reduced seizure frequency following functional elect… | 24763138 |
| **Tier 1B** | — | KRE-028 | ***GRIN2A*** | p.Pro552Arg | GoF | 1 | Epilepsy-Aphasia Spectrum / Early-Onset D… | FDA-approved NMDA channel blockers (memantine) reduced excitotoxic charge transfer in vitro; standard epilepsy-aphasia care includes valproate… | 28099478 |
| **Tier 1B** | — | KRE-029 | ***GRIN2B*** | p.Asn615Ile | GoF | 1 | West Syndrome / DEE27 (Infantile Epilepti… | Standard infantile spasms therapies (vigabatrin, ACTH/prednisolone); NMDA antagonists (memantine) evaluated on a case-by-case basis after functi… | 24272827 |
| **Tier 1B** | — | KRE-222 | ***KCNA2*** | p.Leu298Phe | GoF | 1 | KCNA2 Gain-of-Function Developmental and… | 4-Aminopyridine (4-AP / dalfampridine, a direct Kv1.2 potassium channel blocker) is targeted precision therapy for KCNA2 gain-of-function varian… | 25751627 |
| **Tier 1B** | Drug Caution | KRE-142 | ***KCNQ5*** | p.Pro369Arg | GoF | 1 | MRD46 / KCNQ5 Gain-of-Function Developmen… | Strictly avoid Kv7/KCNQ channel openers (e.g., retigabine/ezogabine) which would exacerbate gain-of-function; manage with broad-spectrum ASMs (v… | 28669405 |
| **Tier 1B** | — | KRE-093 | ***KCNT2*** | p.Arg190His | GoF | 1 | DEE57 (KCNT2 Developmental and Epileptic… | Quinidine directly blocks hyperactive KCNT2 GoF currents in vitro and achieved substantial seizure reduction and EEG improvement as targeted add… | 29740868 |
| **Tier 1B** | — | KRE-206 | ***NALCN*** | p.Tyr578Ser | GoF | 1 | CLIFAHDD Syndrome (Congenital Contracture… | No approved selective NALCN blocker; supportive ASM management (valproate, levetiracetam, benzodiazepines) and respiratory/apnea monitoring; ace… | 25683120 |
| **Tier 1B** | — | KRE-080 | ***PIK3CA*** | p.His1047Arg | GoF | 1 | Hemimegalencephaly / Focal Cortical Dyspl… | Epilepsy surgery (hemispherotomy or focal resection) for refractory seizures; PI3K-alpha inhibition (alpelisib) or mTOR inhibition investigated… | 22729223 |
| **Tier 1B** | — | KRE-126 | ***RHEB*** | p.Tyr35Leu | GoF | 1 | FCD Type II (Brain-Somatic RHEB Focal Cor… | Surgical resection of the FCD II lesion is first-line curative therapy; mTORC1 inhibitors (rapamycin/everolimus) rescued neuronal migration defe… | 31337748 |
| **Tier 1B** | — | KRE-034 | ***SLC1A3*** | p.Pro290Arg | Mixed LoF/GoF | 1 | Episodic Ataxia Type 6 (EA6) with Seizure… | Acetazolamide may attenuate episodic ataxia attacks in some EA6 patients; standard ASMs (valproate, levetiracetam) used for comorbid generalized… | 16116111 |
| **Tier 1B** | — | KRE-162 | ***SLC25A12*** | p.Gln590Arg | LoF | 1 | DEE39 (AGC1 Deficiency / Global Cerebral… | PRECISION METABOLIC THERAPY: Ketogenic diet (carbohydrate-restricted high-fat diet) bypasses glycolytic malate-aspartate shuttle dependence, dra… | 19641205 |
| **Tier 1B** | Drug Caution | KRE-160 | ***SLC6A1*** | p.Ser295Leu | LoF | 1 | SLC6A1-Related Childhood Absence & Myoclo… | Valproate, ethosuximide, lamotrigine, and ketogenic diet are most effective for absence and myoclonic-atonic seizures (ethosuximide suppressed s… | 33241211 |
| **Tier 1B** | — | KRE-174 | ***STRADA*** | p.Asp281fs | LoF | 1 | PMSE / Pretzel Syndrome (Polyhydramnios… | PRECISION mTOR THERAPY: Sirolimus (rapamycin, mTORC1 inhibitor) directly corrects mTORC1 hyperactivity, dramatically reducing intractable seizur… | 27170158 |
| **Tier 1B** | — | KRE-112 | ***SZT2*** | p.Arg25Ter | LoF | 1 | DEE18 (SZT2 Infantile Epileptic Encephalo… | Broad-spectrum ASMs (valproate, levetiracetam, clobazam, topiramate) and ketogenic diet; mTORC1 inhibitors (everolimus/sirolimus) are mechanisti… | 23932106 |
| **Tier 1B** | — | KRE-136 | ***TCF4*** | p.Arg580Trp | Dom.-Neg. | 1 | Pitt-Hopkins Syndrome (PTHS) | Broad-spectrum ASMs (valproate, levetiracetam, lamotrigine, clobazam) for epilepsy (~40–50% of PTHS, higher with bHLH missense variants); acetaz… | 17436254 |
| **Tier 2** | Avoid SCB | KRE-293 | ***SAMD12*** | p.(=) [Intron 4 (TTTCA)n/(T… | GoF | 82 | Benign Adult Familial Myoclonic Epilepsy… | Valproate, clonazepam, levetiracetam, and perampanel are highly effective for cortical tremor and myoclonus; AVOID sodium channel blockers (phen… | 29507423 |
| **Tier 2** | Avoid VPA | KRE-082 | ***POLG*** | p.Trp748Ser | LoF | 40 | Alpers-Huttenlocher Syndrome / MIRAS (Mit… | STRICTLY AVOID VALPROATE (risk of irreversible acute hepatic failure). Manage focal/occipital status with levetiracetam, clobazam, lacosamide, o… | 16040135 |
| **Tier 2** | Avoid SCB | KRE-263 | ***PPT1*** | p.Arg122Trp | LoF | 40 | CLN1 Disease (Infantile Neuronal Ceroid L… | Antimyoclonic ASMs (valproate, levetiracetam, clonazepam, zonisamide, perampanel); AVOID sodium-channel blockers (carbamazepine, phenytoin, lamo… | 7637805 |
| **Tier 2** | Avoid SCB | KRE-264 | ***CLN5*** | p.Tyr392Ter | LoF | 30 | CLN5 Disease (Finnish Variant Late-Infant… | Antimyoclonic ASMs (valproate, levetiracetam, clonazepam, topiramate, perampanel); AVOID phenytoin, carbamazepine, and lamotrigine which exacerb… | 9662406 |
| **Tier 2** | Avoid SCB | KRE-265 | ***CLN8*** | p.Arg24Gly | LoF | 22 | Northern Epilepsy (Progressive Epilepsy w… | Clonazepam is classically the most effective ASM for controlling tonic-clonic seizures in Northern epilepsy; valproate and levetiracetam are add… | 10508524 |
| **Tier 2** | Avoid SCB | KRE-266 | ***NEU1*** | p.Ser182Gly | LoF | 17 | Sialidosis Type I (Cherry-Red Spot Myoclo… | Antimyoclonic regimen combining perampanel, levetiracetam, clonazepam, valproate, piracetam, or zonisamide; strictly AVOID sodium-channel blocke… | 19473359 |
| **Tier 2** | Avoid SCB | KRE-056 | ***KCNC1*** | p.Arg320His | Dom.-Neg. | 16 | MEAK (Myoclonus Epilepsy and Ataxia due t… | Valproate, clonazepam, levetiracetam, piracetam, and zonisamide/perampanel for disabling cortical myoclonus; strictly avoid phenytoin, carbamaze… | 25401298 |
| **Tier 2** | Avoid SCB | KRE-168 | ***MFSD8*** | p.Thr294Lys | LoF | 14 | CLN7 Disease (Variant Late-Infantile Neur… | Broad-spectrum anti-myoclonic ASMs (valproate, levetiracetam, clonazepam, zonisamide, lamotrigine); avoid phenytoin and carbamazepine. Supportiv… | 19201763 |
| **Tier 2** | Avoid SCB | KRE-167 | ***CLN6*** | p.Glu72Ter | LoF | 13 | CLN6 Disease (Variant Late-Infantile Neur… | Anti-myoclonic broad-spectrum ASMs (valproate, levetiracetam, clonazepam, zonisamide, topiramate); avoid phenytoin and carbamazepine which aggra… | 11791207 |
| **Tier 2** | Avoid SCB | KRE-233 | ***DHDDS*** | p.Arg211Gln | Dom.-Neg. | 11 | Developmental Delay and Seizures with or… | Antimyoclonic agents (valproate, levetiracetam, clonazepam, zonisamide, perampanel) for cortical myoclonus and generalized seizures; avoid pheny… | 34382076 |
| **Tier 2** | Avoid SCB | KRE-195 | ***ZEB2*** | p.Arg695Ter | Haploinsuff. | 9 | Mowat-Wilson Syndrome (MWS) with Age-Depe… | Valproate, ethosuximide, clobazam, and levetiracetam are the most effective agents for MWS focal/atypical absence seizures and sleep-activated d… | 29300389 |
| **Tier 2** | Avoid SCB | KRE-022 | ***GABRA1*** | p.Ala322Asp | LoF | 8 | Autosomal Dominant Juvenile Myoclonic Epi… | GABAergic / broad-spectrum ASMs (valproate, levetiracetam, lamotrigine, clobazam); avoid carbamazepine and phenytoin which can aggravate myoclon… | 11992121 |
| **Tier 2** | Drug Caution | KRE-012 | ***KCNQ2*** | p.Arg201Cys | GoF | 8 | KCNQ2 GoF Encephalopathy with Neonatal No… | Avoid Kv7 channel openers (which worsen GoF); standard Na+ channel blockers are typically less effective than in LoF DEE7. Supportive respirator… | 28139826 |
| **Tier 2** | Avoid SCB | KRE-103 | ***TBC1D24*** | p.Asp147His | LoF | 7 | FIME / EIEE16 (Familial Infantile Myoclon… | Valproate, levetiracetam, clobazam, and piracetam/zonisamide for cortical myoclonus; avoid phenytoin/carbamazepine which can aggravate myoclonic… | 20727515 |
| **Tier 2** | Avoid SCB | KRE-117 | ***GOSR2*** | p.Gly144Trp | LoF | 5 | EPM6 (North Sea Progressive Myoclonus Epi… | Anti-myoclonic polytherapy (valproate, levetiracetam, clonazepam, zonisamide, perampanel, piracetam) and ketogenic diet; avoid sodium channel bl… | 21549339 |
| **Tier 2** | Drug Caution | KRE-229 | ***SYT1*** | p.Ile368Thr | Dom.-Neg. | 5 | Baker-Gordon Syndrome (SYT1-Associated Ne… | Supportive neurodevelopmental and movement disorder management; avoid overtreatment of non-epileptic paroxysmal hyperkinetic episodes (video-EEG… | 30107533 |
| **Tier 2** | Avoid SCB | KRE-232 | ***AP2M1*** | p.Arg170Trp | LoF | 4 | Developmental and Epileptic Encephalopath… | Broad-spectrum ASMs effective in myoclonic-atonic epilepsy (valproate, ethosuximide, clobazam, levetiracetam, lamotrigine) and ketogenic diet; a… | 31104773 |
| **Tier 2** | Avoid SCB | KRE-196 | ***CNKSR2*** | p.Arg712Ter | LoF | 4 | X-Linked Epilepsy-Aphasia Spectrum / DEE… | DEE-SWAS / CSWS-directed therapy: high-dose benzodiazepines (clobazam/diazepam), pulse corticosteroids (prednisolone), valproate, ethosuximide… | 28098945 |
| **Tier 2** | Drug Caution | KRE-240 | ***COL4A1*** | p.Gly1236Arg | Dom.-Neg. | 4 | COL4A1-Related Brain Small-Vessel Disease… | Targeted focal antiseizure medications (oxcarbazepine, levetiracetam, lacosamide; vigabatrin/ACTH if infantile spasms); critical cerebrovascular… | 15905400 |
| **Tier 2** | Drug Caution | KRE-300 | ***TBC1D24*** | p.Arg242Cys | LoF | 4 | DOORS Syndrome (Deafness, Onychodystrophy… | Broad-spectrum anti-seizure therapy (valproate, levetiracetam, clobazam, phenobarbital) and ketogenic diet; avoid aggressive status epilepticus… | 24291220 |
| **Tier 2** | Drug Caution | KRE-143 | ***CACNA1B*** | p.Leu1222Argfs*29 | LoF | 3 | NEDSUPD (CACNA1B Progressive Epilepsy-Dys… | Broad-spectrum ASMs (valproate, levetiracetam, clobazam, vigabatrin/ACTH for spasms) and ketogenic diet for refractory epilepsy; tetrabenazine… | 30982612 |
| **Tier 2** | Drug Caution | KRE-013 | ***KCNQ3*** | p.Arg230His | GoF | 3 | KCNQ3 GoF Neurodevelopmental Disorder wit… | Standard antiseizure regimens for sleep-activated discharges (e.g., clobazam, valproate, corticosteroids where ESES/DEE-SWAS emerges); avoid Kv7… | 31187889 |
| **Tier 2** | Avoid SCB | KRE-169 | ***KCTD7*** | p.Arg99Ter | LoF | 3 | EPM3 (KCTD7 Progressive Myoclonus Epileps… | Anti-myoclonic ASMs (valproate, clonazepam, levetiracetam, piracetam, zonisamide, perampanel); strictly avoid sodium channel blockers (phenytoin… | 17455289 |
| **Tier 2** | Avoid SCB | KRE-119 | ***PRICKLE1*** | p.Arg104Gln | LoF | 3 | EPM1B (Progressive Myoclonus Epilepsy wit… | Anti-myoclonic broad-spectrum ASMs (valproate, levetiracetam, clonazepam, zonisamide); avoid phenytoin which can exacerbate cerebellar ataxia an… | 18976727 |
| **Tier 2** | Avoid SCB | KRE-246 | ***SYNGAP1*** | p.Arg1240Ter | Haploinsuff. | 3 | SYNGAP1 Developmental and Epileptic Encep… | Broad-spectrum generalized ASMs (valproate, lamotrigine, ethosuximide, clobazam, cannabidiol) for eyelid myoclonia and myoclonic-atonic seizures… | 30541864 |
| **Tier 2** | Avoid SCB | KRE-231 | ***CPLX1*** | p.Cys105Ter | LoF | 2 | Developmental and Epileptic Encephalopath… | Antimyoclonic antiseizure regimens (valproate, levetiracetam, benzodiazepines, zonisamide, ketogenic diet); avoid sodium channel blockers that c… | 28422131 |
| **Tier 2** | Drug Caution | KRE-059 | ***GRIN1*** | p.Asp552Glu | LoF | 2 | GRIN1-Related Neurodevelopmental Disorder… | Broad-spectrum ASMs (levetiracetam, valproate, clobazam, vigabatrin for spasms); avoid NMDA antagonists in functionally confirmed LoF GRIN1 alle… | 27164704 |
| **Tier 2** | Drug Caution | KRE-223 | ***KCNB1*** | p.Arg306Cys | LoF | 2 | KCNB1-Related Developmental and Epileptic… | No approved Kv2.1-specific modulator; broad-spectrum ASMs (valproate, levetiracetam, clobazam, ACTH/steroids for spasms) and ketogenic diet; avo… | 28806457 |
| **Tier 2** | Drug Caution | KRE-031 | ***SLC1A2*** | p.Gly82Arg | Mixed LoF/GoF | 2 | DEE41 (SLC1A2 / EAAT2 Epileptic Encephalo… | No approved targeted EAAT2 rescue therapy yet; avoid excitotoxicity-amplifying agents. Broad-spectrum ASMs (valproate, clobazam, vigabatrin, ket… | 27476654 |
| **Tier 2** | Drug Caution | KRE-037 | ***SLC6A1*** | p.Ala288Val | LoF | 2 | Epilepsy with Myoclonic-Atonic Seizures (… | Valproate, ethosuximide, lamotrigine, and ketogenic diet are frequently effective for myoclonic-atonic and absence seizures; avoid tiagabine (GA… | 25865495 |
| **Tier 2** | Avoid SCB | KRE-110 | ***YWHAG*** | p.Arg132Cys | Dom.-Neg. | 2 | DEE56 (YWHAG Early-Onset Developmental an… | Valproate, levetiracetam, clobazam, and ethosuximide (for absence/myoclonic seizures); avoid sodium channel blockers if myoclonic seizures predo… | 28777935 |
| **Tier 2** | Avoid SCB | KRE-166 | ***CLN3*** | p.Arg334Cys | LoF | 1 | CLN3 Disease / Juvenile Neuronal Ceroid L… | Valproate, lamotrigine, levetiracetam, and clonazepam are preferred ASMs; avoid carbamazepine and phenytoin (which can worsen myoclonus and atax… | 9311735 |
| **Tier 2** | Drug Caution | KRE-144 | ***GABRA2*** | p.Thr292Lys | LoF | 1 | DEE78 (GABRA2 Early-Onset Developmental a… | GABA-enhancing and broad-spectrum ASMs (clobazam, valproate, phenobarbital, vigabatrin, topiramate) and ketogenic diet; avoid GABA(A) antagonist… | 29961870 |
| **Tier 2** | Drug Caution | KRE-097 | ***GABRA5*** | p.Val294Leu | Mixed LoF/GoF | 1 | DEE79 (GABRA5 Developmental and Epileptic… | Broad-spectrum ASMs (valproate, clobazam, levetiracetam, topiramate) and ketogenic diet; avoid neurosteroid/benzodiazepine regimens that paradox… | 29961870 |
| **Tier 2** | Drug Caution | KRE-096 | ***GABRB2*** | p.Thr287Pro | Dom.-Neg. | 1 | DEE92 / Early Myoclonic Encephalopathy (G… | GABAergic enhancers (clobazam, clonazepam, phenobarbital, vigabatrin, valproate) and ketogenic diet; avoid agents that antagonize GABA(A) neurot… | 27789573 |
| **Tier 2** | Drug Caution | KRE-019 | ***HCN1*** | p.Ser272Pro | GoF | 1 | DEE24 (Early Infantile Epileptic Encephal… | Broad-spectrum ASMs (valproate, levetiracetam, benzodiazepines); avoid medications that exacerbate Ih-driven hyperexcitability. | 24747641 |
| **Tier 2** | Drug Caution | KRE-054 | ***KCNB1*** | p.Ser347Arg | LoF | 1 | DEE26 (KCNB1 Developmental and Epileptic… | Valproate, levetiracetam, clobazam, ACTH/steroids (for spasms), and ketogenic diet; avoid drugs that further compromise delayed-rectifier repola… | 25251459 |
| **Tier 2** | Drug Caution | KRE-141 | ***KCNH5*** | p.Arg327His | GoF | 1 | DEE112 (KCNH5 Early-Onset Developmental a… | Broad-spectrum ASMs (valproate, clobazam, levetiracetam, lamotrigine) and ketogenic diet; avoid K+ channel activators. Selective EAG2 blockers r… | 23647072 |
| **Tier 2** | Avoid SCB | KRE-137 | ***NEXMIF*** | p.Arg322Ter | LoF | 1 | XLID98 / NEXMIF Female Myoclonic-Absence… | Valproate, ethosuximide, levetiracetam, clobazam, zonisamide, and ketogenic diet; avoid sodium channel blockers (carbamazepine, phenytoin) which… | 27357416 |
| **Tier 2** | Drug Caution | KRE-107 | ***PPP3CA*** | p.His92Arg | LoF | 1 | DEE91 (PPP3CA Developmental and Epileptic… | Broad-spectrum ASMs (valproate, levetiracetam, clobazam, vigabatrin/ACTH for spasms) and ketogenic diet; avoid calcineurin inhibitors (tacrolimu… | 28942967 |
| **Tier 2** | Drug Caution | KRE-069 | ***SNAP25*** | p.Val48Phe | Dom.-Neg. | 1 | SNAP25-Related Developmental and Epilepti… | Valproate, levetiracetam, lamotrigine, and clobazam; avoid agents that worsen generalized myoclonic/absence discharges. | 25003006 |
| **Tier 2** | Avoid SCB | KRE-135 | ***UBE3A*** | p.Arg506Cys | LoF | 1 | Angelman Syndrome (Maternally Imprinted U… | Clobazam, levetiracetam, valproate, ethosuximide, and ketogenic/low-glycemic-index diet (LGIT); avoid carbamazepine/oxcarbazepine/vigabatrin whi… | 10647363 |

**Supplementary Table S8: All 15 Multi-Mechanism and Bidirectional (GoF + LoF) Hotspot Genes**

**Supplementary Table S8.** All 15 multi-mechanism genes in Release v2.4 (out of 47 multi-variant genes), highlighting the 6 bidirectional GoF + LoF genes (15.5-fold enriched in multi-variant ion-channel genes; Fisher's *p* = 0.0094).

| **Gene** | **Molecular Class** | **Variants** | **Cases** | **Bidirectional?** | **GoF/Mixed** | **LoF/DN/Haplo** | **Mechanisms Observed** |
| --- | --- | --- | --- | --- | --- | --- | --- |
| ***SCN1A*** | Na+ Channel | 7 | 47 | Yes (GoF+LoF) | 2 | 5 | GoF, Haploinsuff., LoF, Mixed LoF/GoF |
| ***SCN2A*** | Na+ Channel | 6 | 51 | Yes (GoF+LoF) | 5 | 1 | GoF, LoF, Mixed LoF/GoF |
| ***KCNQ2*** | K+ & HCN Channel | 6 | 36 | Yes (GoF+LoF) | 2 | 4 | Dom.-Neg., GoF, LoF |
| ***GRIN2A*** | Ligand-Gated Channel | 4 | 5 | Yes (GoF+LoF) | 3 | 1 | Dom.-Neg., GoF |
| ***KCNA2*** | K+ & HCN Channel | 3 | 13 | Yes (GoF+LoF) | 2 | 1 | Dom.-Neg., GoF |
| ***SLC1A2*** | Pumps & Transporters | 3 | 5 | Yes (GoF+LoF) | 2 | 1 | Dom.-Neg., Mixed LoF/GoF |
| ***STXBP1*** | Synaptic & Cytoskeleton | 5 | 46 | No | 0 | 5 | Dom.-Neg., LoF |
| ***SLC2A1*** | Pumps & Transporters | 4 | 17 | No | 0 | 4 | Haploinsuff., LoF |
| ***GNAO1*** | Synaptic & Cytoskeleton | 3 | 34 | No | 3 | 0 | GoF, Mixed LoF/GoF |
| ***KCNB1*** | K+ & HCN Channel | 3 | 4 | No | 0 | 3 | Dom.-Neg., LoF |
| ***GABRG2*** | Ligand-Gated Channel | 2 | 38 | No | 0 | 2 | Dom.-Neg., LoF |
| ***TSC1*** | mTOR & GATOR1 | 2 | 31 | No | 0 | 2 | Haploinsuff., LoF |
| ***TUBA1A*** | Synaptic & Cytoskeleton | 2 | 11 | No | 0 | 2 | Dom.-Neg., LoF |
| ***GRIN1*** | Ligand-Gated Channel | 2 | 6 | No | 0 | 2 | Dom.-Neg., LoF |
| ***NPRL2*** | mTOR & GATOR1 | 2 | 4 | No | 0 | 2 | Haploinsuff., LoF |

**Supplementary Table S9: All 26 Benjamini–Hochberg FDR-Significant Phenotype–Class Biomarkers**

**Supplementary Table S9.** All 26 Benjamini–Hochberg FDR-significant molecular-class × electroclinical/imaging biomarker associations (out of 162 tested pairs; *q* < 0.05).

| **#** | **Molecular Class** | **Electroclinical / Imaging Biomarker** | **In-Class vs. Rest** | **OR** | **Raw *p*** | **BH-FDR *q*** |
| --- | --- | --- | --- | --- | --- | --- |
| 1 | mTOR & GATOR1 | MRI: Cortical Malformation (MCD/FCD) | 86.4% vs. 10.4% | 54.38 | 2.44 × 10^-14^ | 3.95 × 10^-12^ |
| 2 | Mito., Metabolic & PME | Sz: Myoclonic | 92.2% vs. 45.0% | 14.37 | 8.72 × 10^-11^ | 7.06 × 10^-9^ |
| 3 | mTOR & GATOR1 | Sz: Myoclonic | 4.5% vs. 56.8% | 0.04 | 1.13 × 10^-6^ | 6.12 × 10^-5^ |
| 4 | Mito., Metabolic & PME | MRI: Basal Ganglia / Metabolic MRS | 37.3% vs. 9.6% | 5.57 | 4.19 × 10^-6^ | 0.0002 |
| 5 | Mito., Metabolic & PME | EEG: Giant SEPs | 13.7% vs. 0.4% | 39.45 | 1.99 × 10^-5^ | 0.0006 |
| 6 | mTOR & GATOR1 | MRI: Cerebral/Cerebellar Atrophy | 4.5% vs. 48.2% | 0.05 | 2.57 × 10^-5^ | 0.0007 |
| 7 | Mito., Metabolic & PME | EEG: Photoparoxysmal | 21.6% vs. 4.0% | 6.57 | 0.0001 | 0.0027 |
| 8 | Chromatin & NDD | Sz: Absence / Atypical Absence | 56.1% vs. 25.1% | 3.81 | 0.0001 | 0.0029 |
| 9 | Na+ Channel | MRI: Normal / Initially Normal | 95.5% vs. 58.6% | 14.82 | 0.0004 | 0.0066 |
| 10 | Ligand-Gated Channel | EEG: Sleep-Potentiated / ESES | 27.6% vs. 5.5% | 6.5 | 0.0005 | 0.0084 |
| 11 | Ligand-Gated Channel | MRI: Normal / Initially Normal | 89.7% vs. 58.3% | 6.2 | 0.0006 | 0.0085 |
| 12 | Mito., Metabolic & PME | MRI: Cerebral/Cerebellar Atrophy | 66.7% vs. 40.6% | 2.93 | 0.0010 | 0.0121 |
| 13 | Chromatin & NDD | MRI: Corpus Callosum Anomaly | 56.1% vs. 28.6% | 3.19 | 0.0010 | 0.0121 |
| 14 | mTOR & GATOR1 | MRI: Normal / Initially Normal | 27.3% vs. 64.0% | 0.21 | 0.0010 | 0.0121 |
| 15 | Mito., Metabolic & PME | MRI: Normal / Initially Normal | 41.2% vs. 65.5% | 0.37 | 0.0015 | 0.0166 |
| 16 | Mito., Metabolic & PME | Sz: Status Epilepticus / EPC | 31.4% vs. 12.9% | 3.1 | 0.0026 | 0.0264 |
| 17 | mTOR & GATOR1 | EEG: Generalized Spike/Polyspike | 4.5% vs. 33.8% | 0.09 | 0.0033 | 0.0316 |
| 18 | Synaptic & Cytoskeleton | Sz: Status Epilepticus / EPC | 4.5% vs. 19.2% | 0.2 | 0.0037 | 0.0333 |
| 19 | K+ & HCN Channel | MRI: Cortical Malformation (MCD/FCD) | 0.0% vs. 17.9% | 0.0 | 0.0041 | 0.0351 |
| 20 | Na+ Channel | Sz: Febrile / Fever-Sensitive | 40.9% vs. 15.1% | 3.89 | 0.0051 | 0.0411 |
| 21 | Synaptic & Cytoskeleton | MRI: Cortical Malformation (MCD/FCD) | 27.3% vs. 12.8% | 2.55 | 0.0074 | 0.0459 |
| 22 | Mito., Metabolic & PME | Sz: Absence / Atypical Absence | 13.7% vs. 32.5% | 0.33 | 0.0067 | 0.0459 |
| 23 | Mito., Metabolic & PME | EEG: Burst-Suppression | 27.5% vs. 11.6% | 2.87 | 0.0071 | 0.0459 |
| 24 | Mito., Metabolic & PME | MRI: Cortical Malformation (MCD/FCD) | 3.9% vs. 18.5% | 0.18 | 0.0064 | 0.0459 |
| 25 | Pumps & Transporters | MRI: Cortical Malformation (MCD/FCD) | 0.0% vs. 17.7% | 0.0 | 0.0070 | 0.0459 |
| 26 | mTOR & GATOR1 | Sz: Absence / Atypical Absence | 4.5% vs. 31.3% | 0.1 | 0.0063 | 0.0459 |

**Supplementary Table S10: Structural Protein Domain Localization Across Eight Functional Categories**

**Supplementary Table S10.** Structural protein-domain localization across all 300 variants stratified by ion-channel versus non-channel functional motifs.

| **Structural Protein Domain Category** | **Variants** | **Cases** | **GoF (%)** | **Early Onset ≤12m (%)** | **Tier 1A/1B Therapy (%)** |
| --- | --- | --- | --- | --- | --- |
| Non-Channel: Structural / Regulatory / Other | 97 | 856 | 12.4% | 59.8% | 30.9% |
| Non-Channel: Catalytic / Enzymatic Core | 61 | 620 | 6.6% | 59.0% | 57.4% |
| Channel: Pore / S5–S6 / M2–M3 Gate | 37 | 143 | 62.2% | 73.0% | 56.8% |
| Non-Channel: Transmembrane / Transport Core | 37 | 223 | 8.1% | 62.2% | 51.4% |
| Channel: Voltage Sensor (S4) | 25 | 157 | 68.0% | 72.0% | 60.0% |
| Channel: C/N-Terminal / Cytosolic / Other | 16 | 95 | 62.5% | 68.8% | 75.0% |
| Non-Channel: Chromatin / DNA-Binding | 14 | 197 | 7.1% | 21.4% | 14.3% |
| Channel: Ligand-Binding / Gating Linker | 13 | 107 | 30.8% | 69.2% | 61.5% |

**Supplementary Table S11: Bootstrap 95% Confidence Intervals and Hotspot-Trimmed Sensitivity Analyses**

**Supplementary Table S11.** Hotspot-trimmed and leave-one-class-out sensitivity analyses confirming stability of variant-to-case precision-medicine amplification. Full-registry 10,000-iteration bootstrap 95% CIs: Variant Gini = 0.641 (0.597–0.673); Tier 1A–1B Case Share = 58.5% (47.6–68.6%); Tiers 1A–2 Actionable Case Share = 74.4% (65.3–82.1%); Drug-Alert Case Share = 26.0% (17.4–35.7%).

| **Sensitivity Scenario** | **Variants** | **Cases** | **Tier 1A–1B Var. (%)** | **Tier 1A–1B Case (%)** | **Tiers 1A–2 Case (%)** | **Drug Alert Case (%)** |
| --- | --- | --- | --- | --- | --- | --- |
| Full Registry (v2.4, N = 300) | 300 | 2,398 | 47.3% | 58.5% | 74.4% | 26.0% |
| Excluding Top 5 Hotspots (N = 295) | 295 | 2,001 | 47.1% | 57.7% | 72.7% | 27.1% |
| Excluding Top 5% Hotspots (N = 285) | 285 | 1,559 | 46.3% | 53.1% | 67.2% | 29.6% |
| Excluding TSC2 (N = 297) | 297 | 2,191 | 46.8% | 54.6% | 72.0% | 28.5% |
| Excluding Mito./Metabolic/PME (N = 249) | 249 | 1,621 | 45.0% | 63.5% | 70.3% | 14.4% |
| Multi-Case Variants Only (n ≥ 2; N = 220) | 220 | 2,318 | 51.4% | 59.3% | 75.3% | 26.2% |

**Supplementary Table S12: Comparative Positioning Against Existing Genomic and Epilepsy Databases**

**Supplementary Table S12.** Comparative positioning of the Karagöl Research Epilepsy Mutations Database (v2.4) relative to major clinical genomic repositories, gene-level epilepsy catalogs, and family-specific channelopathy portals.

| **Capability / Dimension** | **Karagöl Epilepsy DB (v2.4)** | **ClinVar** | **HGMD Professional** | **Genes4Epilepsy / OMIM** | **Channel Portals (SCN / GRIN)** |
| --- | --- | --- | --- | --- | --- |
| **Scope & Granularity** | Variant-resolved across 213 genes (9 classes; *N* = 300) | Variant-resolved across all human genes (millions) | Variant-resolved across all human diseases (commercial) | Gene- / syndrome-level curated catalogs | Variant-resolved within single ion-channel families |
| **Biophysical Direction (LoF/GoF/DN)** | **Structured on 100%** + mechanistic narrative | Rarely structured (free-text submitter notes) | Not systematically structured | Gene-level summaries only | High-resolution electrophysiology within family |
| **Electroclinical Depth (ILAE/EEG/MRI)** | **Standardized** onset, seizures, EEG, MRI & comorbidities | Minimal (HPO/MedGen name only) | Brief disease phenotype label | Narrative gene/syndrome text | Detailed within family; varies across portals |
| **Variant Case-Count Provenance** | **Explicit reportedCases + caseCountBasis** (2,398 cases) | Lab submission counts (non-patient-level) | Primary literature link; no structured total | Not tracked at variant level | Registry-dependent provenance |
| **Precision Therapy & Contraindications** | **Structured on 100%** + SCB/VPA safety flags | Not provided | Not provided | Limited / narrative only | Available for selected channel genes |
| **Access, Licensing & Bulk Export** | **Open access (CC BY 4.0)**; CSV/TSV/JSON/BibTeX/LLM | Open access (public domain); VCF/XML/TSV | Paid commercial license required | Open web / API (variable licenses) | Open portals; heterogeneous schemas |

**Supplementary Table S13: FAIR Guiding Principles & medRxiv / ICMJE Transparent Reporting Checklist**

**Supplementary Table S13.** Compliance checklist for FAIR Guiding Principles and medRxiv/ICMJE health-sciences preprint screening requirements.

| **Compliance Criterion** | **Standard** | **Implementation in Release v2.4 & medRxiv Preprint** |
| --- | --- | --- |
| **Findable (F1–F4)** | FAIR | Globally unique accessions (KRE-001–KRE-300), HGNC gene symbols, UniProt IDs, RefSeq NM_* transcripts, PubMed PMIDs, and DOIs indexed in a public web portal. |
| **Accessible (A1–A2)** | FAIR | Zero-login HTTPS access at https://www.karagolresearch.com/epilepsy-mutations; full static JSON/CSV/TSV/BibTeX/Markdown exports via client-side Export Studio. |
| **Interoperable (I1–I3)** | FAIR | HGVS sequence nomenclature, ILAE-aligned seizure semiology terms, standardized 9-class molecular taxonomy, and machine-readable JSON/CSV/BibTeX schemas. |
| **Reusable (R1–R1.3)** | FAIR | Creative Commons Attribution 4.0 International (CC BY 4.0) license; explicit per-variant provenance (caseCountBasis, pmid, doi) and reproducible Python scripts. |
| **Ethics & Patient Privacy** | medRxiv / ICMJE | Exclusively published, de-identified aggregate literature counts; zero unpublished clinical cases or patient identifiers; formal IRB exemption statement in Section 5.1–5.2. |
| **Trial, Funding, COI & AI Use** | medRxiv / ICMJE | Explicit non-trial declaration (5.3), no specific funding statement (5.5), full fellowships & unrelated IP conflict-of-interest disclosure (5.6), equal-contribution CRediT statement (5.8), and transparent Use of Artificial Intelligence disclosure (5.9). |
